# Vascular risk, small vessel disease and cognition: ethnoracial profiles in 14 cohorts

**DOI:** 10.64898/2026.12.10.26369811

**Authors:** Nikita K. Husein, Mai P. Ho, Keshuo Lin, Darren M. Lipnicki, David K. E. Chan, Jiyang Jiang, Nikolaos Scarmeas, Giorgos Velonakis, Sokratis Charisis, Ashwati Vipin, Gurveen Kaur Sandhu, Nagaendran Kandiah, Shifu Xiao, Ling Yue, Wei Li, Vincent C. T. Mok, Bonnie Yin Ka Lam, Christopher Chen, Saima Hilal, Ingmar Skoog, Therese Rydberg Sterner, Jessica Samuelsson, Ki Woong Kim, Ji Won Han, Dae Jong Oh, Henry Brodaty, Nicole A. Kochan, Katya Numbers, Murali Krishna, Mahasampath Gowri, Gordon D. Waiter, Kaarin J. Anstey, Nicolas Cherbuin, Ruth Peters, Qun Xu, Roger Ho, Yen-Ching Chen, Jen-Hau Chen, Te-Hsuan Huang, Perminder S. Sachdev, Wei Wen

**Affiliations:** Centre for Healthy Brain Ageing (CHeBA), Discipline of Psychiatry and Mental Health, School of Clinical Medicine, UNSW Sydney, Sydney, NSW, Australia; Institut des Maladies Neurodégénératives, Université de Bordeaux, Bordeaux, France; Stats Central, Mark Wainwright Analytical Centre, UNSW Sydney, Sydney, NSW, Australia; 1st Department of Neurology, Aiginition Hospital, Medical School, National and Kapodistrian University of Athens, Athens, Greece; Department of Neurology, Columbia University, New York, NY, USA; Research Unit of Radiology and Medical Imaging, 2nd Department of Radiology, Attikon University Hospital, Medical School, National and Kapodistrian University of Athens, Athens, Greece; Department of Neurology, Massachusetts General Hospital and Harvard Medical School, Boston, MA, USA; Glenn Biggs Institute for Alzheimer’s and Neurodegenerative Diseases, University of Texas Health Science Center at San Antonio, San Antonio, TX, USA; Dementia Research Centre (Singapore), Lee Kong Chian School of Medicine, Nanyang Technological University, Singapore; Neuroscience and Mental Health Programme, Lee Kong Chian School of Medicine, Nanyang Technological University, Singapore; National Healthcare Group, Singapore; Department of Geriatric Psychiatry, Shanghai Mental Health Center, Shanghai Jiao Tong University School of Medicine, Shanghai, China; Alzheimer’s Disease and Related Disorders Center of Shanghai Jiao Tong University, Shanghai, China; Shanghai Mental Health Center, Shanghai Jiao Tong University School of Medicine, Shanghai, China; Gerald Choa Neuroscience Institute, Li Ka Shing Institute of Health Sciences, and Lui Che Woo Institute of Innovative Medicine, The Chinese University of Hong Kong, Shatin, New Territories, Hong Kong SAR, China; Lau Tat-chuen Research Centre of Brain Degenerative Diseases in Chinese, Division of Neurology, Department of Medicine and Therapeutics, Faculty of Medicine, The Chinese University of Hong Kong, Shatin, New Territories, Hong Kong SAR, China; Memory Aging and Cognition Centre, Department of Pharmacology, Yong Loo Lin School of Medicine, National University of Singapore, Singapore; Saw Swee Hock School of Public Health, National University of Singapore and National University Health System, Singapore; Neuropsychiatric Epidemiology Unit, Department of Psychiatry and Neurochemistry, Institute of Neuroscience and Physiology, Sahlgrenska Academy, at the University of Gothenburg, Mölndal, Sweden; Aging Research Center, Department of Neurobiology, Care Sciences and Society, Karolinska Institutet and Stockholm University, Stockholm, Sweden; Department of Obstetrics and Gynecology, Institute of Clinical Sciences, Sahlgrenska Academy, University of Gothenburg, Sweden; Department of Brain and Cognitive Science, Seoul National University College of Natural Science, Seoul, Republic of Korea; Department of Neuropsychiatry, Seoul National University Bundang Hospital, Seongnam, Republic of Korea; Department of Psychiatry, Seoul National University College of Medicine, Seoul, Republic of Korea; Indian Institute of Public Health, Bangalore, India; Christian Medical College, Vellore, India; Aberdeen Biomedical Imaging Centre, Faculty of Medicine, Health and Life Sciences, University of Aberdeen, UK; UNSW Ageing Futures Institute, UNSW Sydney, Sydney, NSW, Australia; Neuroscience Research Australia (NeuRA), Sydney, NSW, Australia; Centre for Research on Ageing, Health and Wellbeing, Australian National University, Canberra, ACT, Australia; The George Institute for Global Health, Sydney, NSW, Australia; Faculty of Medicine, UNSW Sydney, Sydney, NSW, Australia; Department of Neurology, Ren Ji Hospital, School of Medicine, Shanghai Jiao Tong University, Shanghai, China; Renji-UNSW CHeBA Neurocognitive Center, Ren Ji Hospital, School of Medicine, Shanghai Jiao Tong University, Shanghai, China; Institute for Health Innovation and Technology (iHealthtech), National University of Singapore, Singapore; Clinical Department of Psychiatry and Office of the Dean of Medicine, School of Medicine, Hong Kong University of Science and Technology, Hong Kong SAR, China; Institute of Epidemiology and Preventive Medicine, College of Public Health, National Taiwan University, Taipei, Taiwan; Department of Public Health, College of Public Health, National Taiwan University, Taipei, Taiwan; Department of Geriatrics and Gerontology, National Taiwan University Hospital Yunlin Branch, Yunlin County, Taiwan; Department of Internal Medicine, College of Medicine, National Taiwan University, Taipei, Taiwan; Department of Social and Behavioral Sciences, Harvard T.H. Chan School of Public Health, Boston, MA, USA; Neuropsychiatric Institute, Prince of Wales Hospital, Randwick, NSW, Australia

**Author notes:** Corresponding author: Nikita K. Husein, Centre for Healthy Brain Ageing (CHeBA), Discipline of Psychiatry and Mental Health, UNSW Sydney, Sydney, NSW 2052, Australia.

**Keywords:** cerebral small vessel disease, white matter hyperintensities, perivascular spaces, lacunes, hypertension, diabetes, cognition, ethnoracial groups, intracranial volume, individual-participant-data meta-analysis, vascular contributions to cognitive impairment and dementia

## Abstract

**INTRODUCTION:** Cerebral small vessel disease (CSVD) contributes to **dementia, stroke and cognitive decline. Whether** vascular risk **relates** similarly to each marker**, which markers relate** to cognition, and whether profiles differ across ethnoracial groups is **under-explored**.

**METHODS:** Cross-sectional individual-participant-data analysis of 12,**752** adults from 14 international cohorts. Within **each** cohort, white matter hyperintensities (WMH), perivascular spaces (**PVS**), lacunes **and** brain volumes **were regressed on hypertension, diabetes, body mass index, smoking, alcohol, APOE** ε**4 and education, and cognition on these measures. Estimates** were pooled by random-effects meta-analysis with false discovery rate correction**. Cohort**-, age- and sex-adjusted group profiles were compared without and with intracranial-volume adjustment.

**RESULTS:** Hypertension (β, 0.222 SD; 95% CI, 0.**119**–0.**325**) **and** diabetes (β, 0.**182** SD; 95% CI, 0.**091**–0.**273**) **were associated with greater whole-brain WMH (7 cohorts each)**, **as was** each 10 mm Hg **higher** systolic or diastolic pressure **(linear models)**. **Diabetes** was associated with lacune presence **and count** and, in secondary **blood-pressure** analyses, diastolic pressure with **PVS** counts**. Greater WMH was related to lower processing speed, memory and global** cognition**, and more lacunes to lower global cognition and memory**. **Hypertension–WMH and diabetes**–WMH associations **were present within each main ethnoracial group and** varied little by **ethnoracial** group or sex. **However, groups with more vascular risk did not have greater WMH.**

**DISCUSSION:** Individuals with more vascular risk had more WMH and lacunes, which related to poorer cognition, with similar risk–WMH associations across ethnoracial groups. The between-group mismatch partly attenuated with head-size adjustment and was largely **confounded with cohort. Neuroimaging therefore** complements, but does not replace, vascular-risk assessment.

**Trial registration:** Not applicable; this is an observational secondary analysis of existing cohort data, not a clinical trial.

**HIGHLIGHTS:**

- Hypertension, diabetes and blood pressure were associated with greater WMH
- Diabetes was associated with lacunes; diastolic pressure with perivascular spaces
- WMH and lacunes were associated with both vascular risk and poorer cognition
- Hypertension and diabetes related to greater WMH in each main ethnoracial group

**RESEARCH IN CONTEXT:** 

**Systematic review:** The authors drew on their systematic review and meta-analysis of ethnoracial differences in CSVD markers and vascular risk factors and on PubMed searches for multicohort and individual-participant studies of vascular risk, CSVD markers, and cognition. Most evidence concerns single markers or single populations; participant-level evidence spanning WMH, perivascular spaces, and lacunes across diverse populations is sparse.

**Interpretation:** Vascular risk factors showed marker-specific associations**. Hypertension**, diabetes and blood pressure **were associated** with WMH, **diabetes** with lacunes and diastolic pressure with perivascular spaces. WMH **and lacunes were** also associated with cognition. **Hypertension and diabetes were associated with WMH within each main ethnoracial group; group-level mismatches between risk and WMH were confounded** with **cohort**.

**Future directions:** Longitudinal and interventional **studies** in diverse cohorts, **with adjustment for harmonised** socioeconomic and migration measures, **should test why associations differ by marker** and whether **these** pathways and group differences translate into **cognitive decline and** dementia.

## 1 BACKGROUND

Cerebral small vessel disease (CSVD) contributes to stroke, cognitive impairment and dementia, and is a core component of vascular contributions to cognitive impairment and dementia (VCID). Hypertension and diabetes are among its principal modifiable correlates [1–4].

CSVD is not one uniform lesion process, comprising white matter hyperintensities (WMH), lacunes and perivascular spaces (PVS), which are defined and measured differently. Each of these measures may have partly distinct risk-factor relationships and clinical correlates. Regional brain volumes add structural information that is not pathologically specific [1–4]. Neuroimaging markers of vascular brain injury predict later stroke, dementia and mortality, but the evidence differs by marker [5].

Much of this evidence comes from predominantly White populations [6,7], and comparisons across populations have mostly used published study-level estimates rather than participant-level data. Ethnoracial comparisons also raise two separate questions about levels, rather than associations: whether groups differ in the prevalence of risk factors such as diabetes or hypertension, and whether they differ in neuroimaging marker levels. The answers need not align, because recruitment, measurement, education and social context can influence both, and head size influences volumetric measures [6–13].

Across the literature, participant-level evidence spanning several CSVD markers in diverse populations remains sparse, particularly for PVS. Multicohort analyses have related PVS to cognition and, using harmonised diffusion MRI, vascular risk to white matter microstructure [14,15], and the Multi-Ethnic Study of Atherosclerosis (MESA) has related a multimarker CSVD construct to cognition [16].

An earlier Cohort Studies of Memory in an International Consortium (COSMIC) analysis of 1946 participants from 5 cohorts found no WMH–cognition association after multiple-comparison correction [17]; with 5 cohorts and a single CSVD marker, it could not show whether that null result reflected limited power, measurement or population coverage. COSMIC pools harmonised cohort data from diverse ethnic and sociocultural groups [18–20]. The present study extends that analysis to 14 cohorts (including all 5 from the earlier analysis), additional CSVD markers, structural MRI and a broader set of cognitive outcomes.

The study addressed two primary objectives. The first was to determine whether vascular risk factors (hypertension, diabetes, body mass index [BMI], smoking, alcohol consumption and APOE ε4 carriage) and education show consistent or marker-specific associations with CSVD and structural MRI measures, and whether these MRI measures are associated with cognition. The second was to determine whether vascular-risk, neuroimaging and cognitive profiles differ across ethnoracial groups and, as part of this objective, whether group differences in vascular-risk burden correspond to group differences in brain markers. Both objectives ask whether vascular-risk burden and imaging burden align. From previous evidence, we expected hypertension and diabetes to be associated with greater CSVD burden, most clearly WMH, and greater CSVD burden with poorer cognition; we made no directional prediction for group differences, and these expectations were not preregistered. Primary comparisons involved White (Greece, Sweden, Australia, United Kingdom), East Asian (mainland China, Hong Kong, South Korea, Taiwan, Singapore, United Kingdom) and South Asian participants (India, Singapore, United Kingdom). Black (UK Biobank) and Southeast Asian participants (Singapore) were smaller contrast groups.

## 2 METHODS

### 2.1 Study design and participants

This cross-sectional analysis combined data from 14 international cohorts (Table 1; Figure 1A and B). Nine cohorts are COSMIC member studies and 5 (BIOCIS, EDIS, CU-RISK, Renji and UK Biobank; full names in Table 1A) contributed directly. Cohort details are in eMethods 1 and eTables 1–4 in Supplement 1 [21–36]. The COSMIC protocol has University of New South Wales ethics approval (HC220222) for secondary use of data contributed through COSMIC. Every contributing cohort operated under its own ethics approval and participant consent (eTable 1), and the directly contributing cohorts followed their own data-access requirements (eMethods 2). Eighty CU-RISK participants recorded in the cohort’s masterlist as not included in the study (MRI refusal, ineligibility or incidental findings) were excluded (eMethods 1). Reporting followed STROBE [37].

**Figure 1.**
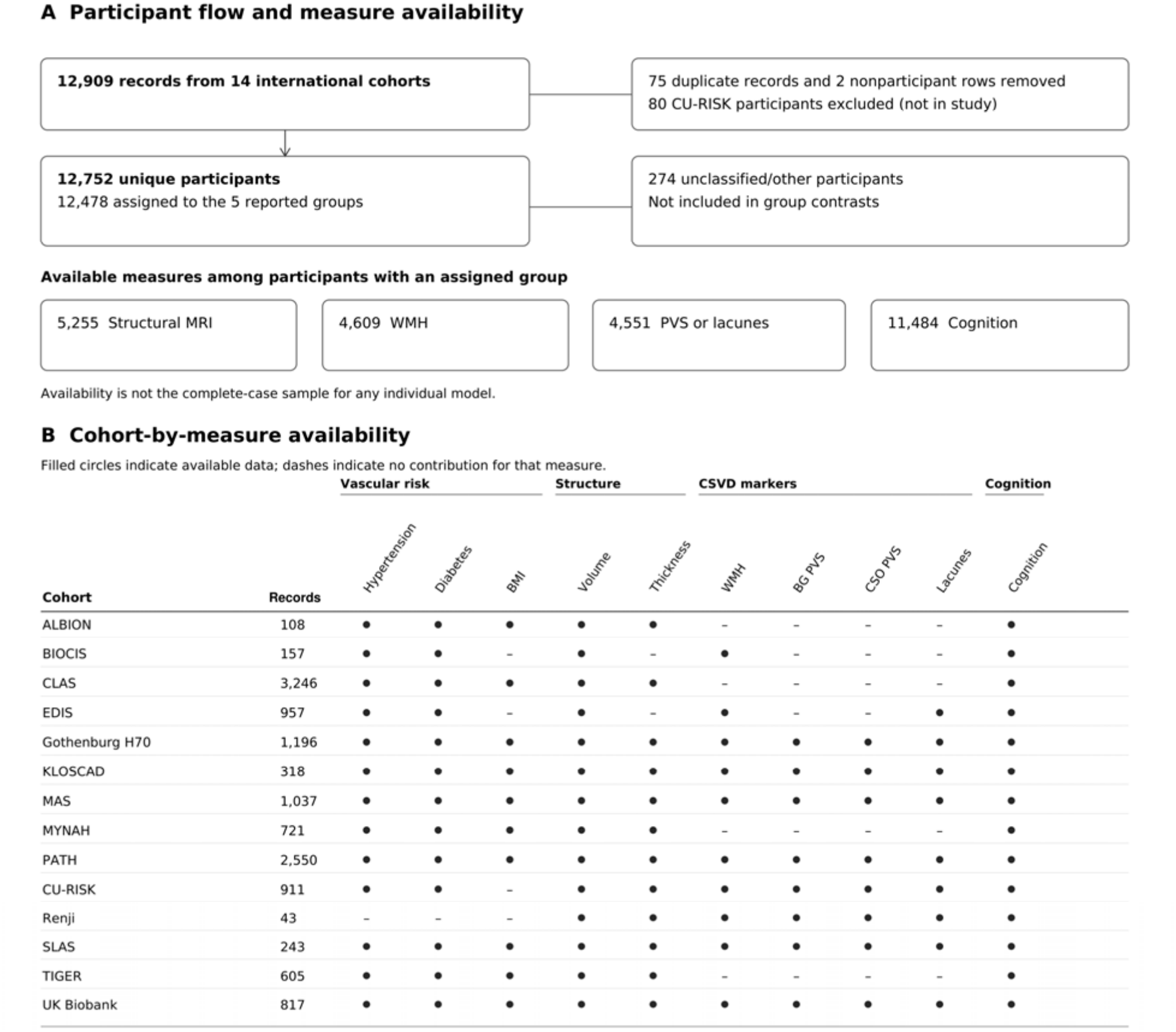
Contributing Cohorts and Participant Flow. A, record selection and reported measure availability among participants with an assigned group. B, cohort-by-measure availability; filled circles indicate a contribution and dashes indicate none. Cohort record counts are before deduplication and exclusion and sum to 12,909; panel A shows the exclusion of 80 CU-RISK participants recorded by the cohort as not included in the study (eMethods 1). Counts and symbols summarise each cohort’s measure availability (eTables 2, 5 and 10); they are not model-specific complete-case counts. The figure uses no colour coding. BG indicates basal ganglia; BMI, body mass index; CSO, centrum semiovale; CSVD, cerebral small vessel disease; PVS, perivascular spaces; WMH, white matter hyperintensities. Eligible WMH availability excludes the 13 CU-RISK measurements that failed quality control; the overall participant count is unchanged.

**Table 1.** Characteristics of the Contributing Cohorts and Participant Sample by Ethnoracial Group.

| **A. Cohort characteristics before deduplication** |  |  |  |  |  |  |  |
| **Cohort** | **N before deduplication** | **Age, mean (SD), y** | **Female, No. (%)** | **Ethnoracial groups** | **Comparative role** |  |  |
|---|---|---|---|---|---|---|---|
| Aiginition Longitudinal Biomarker Investigation Of Neurodegeneration (ALBION) [21] | 108 | 63.1 (10.7) | 69 (63.9) | White | Predominantly single-group; COSMIC member |  |  |
| Biomarkers and Cognition Study, Singapore (BIOCIS) [22] | 157 | 61.6 (12.6) | 85 (54.1) | East Asian | Predominantly single-group |  |  |
| China Longitudinal Aging Study (CLAS) [23,24] | 3246 | 71.5 (8.0) | 1765 (54.4) | East Asian | Predominantly single-group; COSMIC member |  |  |
| Epidemiology of Dementia in Singapore (EDIS) [25] | 957 | 70.2 (6.6) | 495 (51.7) | East / South / Southeast Asian | Multi-group bridge |  |  |
| Gothenburg H70 Birth Cohort Study (Gothenburg H70) [26] | 1196 | 70.8 (0.3) | 640 (53.5) | White | Predominantly single-group; COSMIC member |  |  |
| Korean Longitudinal Study on Cognitive Aging and Dementia (KLOSCAD) [27] | 318 | 71.7 (6.7) | 185 (58.2) | East Asian | Predominantly single-group; COSMIC member |  |  |
| Sydney Memory and Ageing Study (MAS) [28] | 1037 | 78.8 (4.8) | 572 (55.2) | White | Predominantly single-group; COSMIC member |  |  |
| Mysore studies of Natal effects on Ageing and Health (MYNAH) [29] | 721 | 62.4 (5.3) | 313 (43.4) | South Asian | Predominantly single-group; COSMIC member |  |  |
| Personality and Total Health Through Life (PATH) study [30] | 2550 | 66.6 (1.5) | 1234 (48.4) | White | Predominantly single-group; COSMIC member |  |  |
| Chinese University of Hong Kong-Risk Index for Subclinical Brain Lesions (CU-RISK) [31] | 911 | 71.9 (5.1) | 561 (61.6) | East Asian | Predominantly single-group |  |  |
| Renji Cerebral Small Vessel Disease Cohort Study (Renji) [32] | 43 | 65.7 (4.8) | Not interpretable | East Asian | Predominantly single-group |  |  |
| Singapore Longitudinal Ageing Studies (SLAS) [33] | 243 | 73.4 (7.6) | 163 (67.1) | East / South / Southeast Asian | Multigroup; predominantly East Asian; COSMIC member |  |  |
| Taiwan Initiative for Geriatric Epidemiological Research (TIGER) [34] | 605 | 73.2 (5.5) | 326 (53.9) | East Asian | Predominantly single-group; COSMIC member |  |  |
| **Cohort** | **N before deduplication** | **Age, mean (SD), y** | **Female, No. (%)** | **Ethnoracial groups** | **Comparative role** |  |  |
| UK Biobank [35,36] | 817 | 62.7 (6.7) | 465 (56.9) | White / East / South Asian / Black | Multi-group bridge |  |  |
| **B. Characteristics of the deduplicated participant sample** |  |  |  |  |  |  |  |
| **Ethnoracial group** | **N** | **Contributing cohorts** | **Age, mean (SD), y** | **Female, No. (%)** | **MRI, N** | **PVS/lacune data, N** | **Analytic role** |
| Black | 181 | 1 | 62.8 (5.0) | 96 (53.0) | 179 | 181 | Contrast group; identification class per pair |
| East Asian | 5816 | 9 | 71.2 (7.7) | 3233 (55.6) | 2406 | 1746 | Primary comparative |
| South Asian | 1253 | 4 | 64.6 (6.4) | 577 (46.0) | 559 | 478 | Primary comparative |
| Southeast Asian | 337 | 2 | 71.2 (7.1) | 189 (56.1) | 315 | 316 | Contrast group; identification class per pair |
| White | 4891 | 5 | 70.1 (5.7) | 2520 (51.5) | 1796 | 1830 | Primary comparative |
| Unclassified/other | 274 | 4 | 64.0 (7.7) | 159 (58.0) | — | — | Excluded from group contrasts |

Panel A describes 12,909 records before removal of duplicates and nonparticipant rows; panel B describes the 12,752 participants of the analytic sample, after exclusion of 80 CU-RISK participants recorded by the cohort as not included in the study (CU-RISK records in panel A include them). The comparative-role column marks the 9 COSMIC member studies; BIOCIS, EDIS, CU-RISK, Renji, and UK Biobank contributed outside COSMIC. Renji sex codes lacked interpretable labels; no female count is inferred. MRI and CSVD availability are not model-specific complete-case counts. White, East Asian, and South Asian participants form the primary comparative groups; smaller groups are distinguished in expanded analyses. Sources and cohort overlap: eTables 1–4 and 20 in Supplement 1. Abbreviations: CSVD, cerebral small vessel disease; PVS, perivascular spaces; MRI, magnetic resonance imaging. Superscript references identify cohort design, profile, or source-methods publications; their scope is detailed in eTable 4. The EDIS reference describes its Chinese component, and the Renji reference includes controls. Per-cohort composition of the analysed extracts, including participants not assigned to a group, is given in eMethods 1.

### 2.2 Ethnoracial groups

Each cohort recorded race or ethnicity in its own way (eTable 1). UK Biobank used participant-reported ethnic background. Several Asian cohorts recruited from defined Chinese, Korean, Taiwanese or South Indian source populations. The 2 Singapore cohorts contributed more than one group: EDIS drew Chinese, Malay and Indian participants from separate source studies, and SLAS recorded these categories for each participant; they were mapped to East Asian, Southeast Asian and South Asian groups. BIOCIS also recruits Chinese, Indian and Malay participants, but its analysed extract contained Chinese participants only. Cohort-recorded categories were grouped into Black, East Asian, South Asian, Southeast Asian and White categories, which we treated as social and contextual groupings rather than biological ancestry measures [38]. Each broad group combines people of different national origins, languages, cultures and migration histories, and country of birth and migration history could not be harmonised across cohorts. In 9 cohorts every analysed participant had the same recorded category. In MAS and PATH, 98.0% and 95.7% of participants were recorded as White; the remaining 21 and 109 participants, and 144 in SLAS and UK Biobank (mostly UK Biobank participants of mixed ethnicity), were not assigned to a group (274 in total). They were excluded from group contrasts but retained in the pooled association analyses (per-cohort composition in eMethods 1). White, East Asian and South Asian participants formed the primary comparative groups. Black participants (UK Biobank only) and Southeast Asian participants (EDIS and the Singapore Longitudinal Ageing Studies [SLAS]) were smaller contrast groups, kept separate from the primary three-group comparisons [17–19].

### 2.3 Vascular risk factors

The pooled association analyses examined hypertension, diabetes, BMI (analysed as a continuous exposure, because cut-offs differ across populations [39]), current smoking, heavy alcohol consumption, APOE ε4 carriage and education. Ascertainment differed across cohorts (self-report, clinical diagnosis, medication, measured blood pressure or laboratory values), and each variable was harmonised to a common analysis definition (eMethods 3 and eTable 5). Education, in years or a years-equivalent, served as the socioeconomic measure and covariate. Smoking was analysed as current vs never; former smokers were excluded from this comparison, and never smokers were identified from items that distinguished never from former smoking in each contributing cohort (eMethods 3). Alcohol was analysed as heavy vs moderate consumption, where heavy was the cohort’s highest consumption category (eg, 5 or more drinks on a drinking day at least 2 to 3 times a week; in UK Biobank, which recorded frequency only, daily or almost daily drinking). High cholesterol was compared across ethnoracial groups but was not an exposure in the pooled association analyses. Depression was also modelled, because it was part of the original exposure set and its tests remain in the multiple-testing families, but it is not interpreted, because cohort definitions mixed screening-scale thresholds with clinical diagnoses and could not be reconciled (eMethods 3; eTables 6 and 7).

### 2.4 MRI measures

MRI measures were whole-brain, periventricular and deep WMH; regional and global structural measures; basal-ganglia, centrum-semiovale and total PVS counts; and lacune counts or presence (eMethods 4; eTables 8–10). Eligible WMH data were harmonised with location-scale ComBat and eligible structural volumes with ComBat-GAM. Measures outside harmonisation strata retained native values, and all measures were standardised within cohort (eMethods 4 and 5) [40,41]. Thirteen CU-RISK WMH measurements were excluded because visual inspection showed failed WMH segmentation (eTable 9). WMH were quantified mainly with UBO Detector [42], and volumetric models included estimated total intracranial volume (eTIV). PVS were quantified with Long-PVSUNet [43]. Lacunes were rated centrally following STRIVE definitions, in a seven-cohort exercise and a separate UK Biobank exercise with different protocols [4,44]. EDIS lacunes had been rated by the cohort’s own graders under STRIVE criteria, outside these exercises (eMethods 4). Interrater agreement was fair in the seven-cohort exercise (Cohen κ, 0.32; 95% CI, 0.15–0.48; 120 double-rated scans) and substantial in UK Biobank (κ, 0.72; 78 scans). In the seven-cohort exercise, counts from 2 raters could be summed without lesion-level deduplication (eMethods 4; eTable 11). Markers were analysed separately, not as a composite score [4].

### 2.5 Cognition

Cognition comprised a screening-based global score and memory, processing-speed, executive-function and language scores. The global score was the Mini-Mental State Examination or the cohort’s equivalent screen (eg, the Montreal Cognitive Assessment in BIOCIS and TIGER) and was unavailable in UK Biobank. Domain scores came from each cohort’s neuropsychological tests (eTable 12). All scores were harmonised within cohort by rank-normal transformation, winsorisation, and age, sex and education referencing, following COSMIC procedures (eMethods 3). Group profiles used a separate 3-domain global composite: the within-cohort restandardised mean of the processing-speed, memory and executive-function scores. Neither global score defined impairment. Because instruments differed and scores were referenced within cohort, harmonisation does not produce equivalent cognitive constructs across cohorts, which limits comparison of group-level cognitive scores [45,46].

### 2.6 Statistical analysis

Objective 1 used 2 sets of within-cohort regressions, each pooled across cohorts: (1) each MRI measure regressed on each risk factor (risk–MRI); and (2) each cognitive score regressed on each MRI measure (brain–cognition). Cognitive scores were also regressed on each risk factor (risk–cognition) in the same framework; these associations are reported in eTable 7 as context. Objective 2 compared cohort-adjusted ethnoracial group profiles of vascular risk, MRI measures and cognition, with within-cohort comparisons where a cohort contained more than one group. Primary analyses were the pooled associations for binary risk factors and the three-group (White, East Asian, South Asian) profiles; secondary analyses used continuous exposures and interaction models.

#### 2.6.1 Pooled associations

Cohort-specific regression estimates were pooled by restricted-maximum-likelihood random-effects meta-analysis (eMethods 5) [47]. Models adjusted for age, sex and education (education was omitted when it was the exposure), and WMH and volume models also adjusted for eTIV. Each cohort estimate required at least 30 complete cases and adequate exposure counts. Because risk–MRI estimates were pooled within processing-pipeline strata, they required at least 2 cohorts per stratum; brain–cognition and risk–cognition estimates, which combined pipelines, required at least 4. In practice, all but 1 of the 160 primary risk–MRI estimates drew on 5 or more cohorts (the exception, a nonsignificant alcohol–lacune-count estimate, drew on 4). Analyses were complete-case per model, and sample sizes and cohort counts accompany each estimate. β estimates are SD differences per exposure unit; logistic and negative-binomial models give odds ratios and rate ratios. Blood-pressure estimates are per 10 mm Hg higher pressure. Because the models are linear, each estimate is the same whatever reference pressure is chosen, such as 120/80 mm Hg.

#### 2.6.2 Multiplicity

Primary inference used Benjamini–Hochberg false discovery rate (FDR) families defined by outcome type [48]: 160 risk–MRI tests (5 families), 65 brain–cognition tests (5 families of 13) and, for the supplementary risk–cognition analyses, 21 tests (1 family) (eTable 13). Unrounded q < 0.05 defined significance. Of the 65 brain–cognition tests, the main text reports the 39 for screening-based global cognition, memory and processing speed. These outcomes were chosen because a screening-based global score was a primary cognitive outcome in the earlier COSMIC analysis of 20 ethno-regional groups [18], processing speed is the domain emphasised in diagnostic guidance for vascular cognitive impairment [49], and memory is central to dementia assessment. All 65 are reported in eTable 14, correction was applied within each outcome family, and none of the 26 executive-function or language comparisons met the threshold. Depression tests remained in their implemented families so that the correction was not changed after results were seen; they are not interpreted because cohort definitions were not comparable. q values were recalculated after the WMH exclusion. Full results are in eTables 6, 7 and 14.

#### 2.6.3 Ethnoracial group profiles

Group profiles were marginal means and prevalences from additive models with ethnoracial group, cohort, age and sex, weighting cohorts equally. They describe a modelled cohort mixture, not population prevalence. Three-group omnibus tests and pairwise contrasts formed the primary profile family (eTables 15–17). Contrasts involving Black and Southeast Asian participants were tested in an expanded family and reported as contextual, because each of these groups came from 1 or 2 cohorts (eTable 18). PVS and lacune levels were estimated with the same terms (negative-binomial models for counts; eTable 16), with their three-group omnibus tests corrected as a separate FDR family of 7 outcomes; count contrasts were descriptive (adjusted for age, sex and education, without cohort; eTable 19). Because group and cohort overlap strongly, White–Asian contrasts are identified by UK Biobank alone, the only cohort containing both White and Asian participants, and East Asian–South Asian contrasts by UK Biobank, EDIS and SLAS, depending on the outcome (eTable 20).

WMH and regional volumes scale with head size, which differs across groups and by sex (all models included sex). WMH and volume profiles were therefore estimated without and with eTIV, pooled across cohorts (eTables 21 and 22) and within UK Biobank and EDIS on identical participants (eTables 23 and 24). The eTIV-adjusted contrasts are the appropriate basis for between-group comparison.

#### 2.6.4 Secondary and sensitivity analyses

Secondary analyses examined continuous vascular exposures (blood pressure per 10 mm Hg; BMI per 5 kg/m²) and one-stage cohort-adjusted risk factor × ethnoracial group interactions (eMethods 6; eTables 25 and 26; eFigure 1). Sensitivity analyses addressed bridging-cohort contrasts, socioeconomic adjustment, education stratification, sex modification and ethnoracial-group-protected harmonisation (eMethods 6 and 7; eTables 22 and 27–32). Socioeconomic adjustment was examined within UK Biobank and EDIS, and across every FDR-significant association using household income or occupation in the 8 cohorts that recorded them. Analyses with incomplete results are not reported (eMethods 6).

## 3 RESULTS

### 3.1 Participants

The analysis included 12,752 participants (mean [SD] age, 69.8 [7.2] years; 6774 women, 5912 men and 66 with missing sex data). Ethnoracial group was recorded for 12,478 participants; of these, 11,484 had cognitive data, 5255 had structural MRI, 4609 had eligible WMH measurements and 4551 had PVS or lacune data (Figure 1); the analysis excluded 80 CU-RISK participants recorded by the cohort as not included in the study. Because each model used complete cases, analytic samples were smaller and varied by model; the primary whole-brain WMH models, for example, included 3675 to 3680 participants from 7 cohorts.

### 3.2 Vascular risk factors, CSVD markers, brain structure, and cognition

#### 3.2.1 Vascular risk factors and CSVD markers

In the primary analyses, hypertension and diabetes showed the clearest and most consistent associations with WMH. Each was associated with greater whole-brain, periventricular and deep WMH (whole-brain β, 0.222 SD [95% CI, 0.119–0.325; 3680 participants, 7 cohorts] and 0.182 SD [95% CI, 0.091–0.273; 3675 participants, 7 cohorts]; all 6 estimates in Figure 2A). Current smoking (vs never) and APOE ε4 carriage were also associated with greater WMH, and each year of education with lower WMH; heavy (vs moderate) alcohol consumption (q = 0.084) and BMI (q ≥ 0.084) were not. Twenty-seven of the 160 primary risk–MRI associations met the FDR threshold (eTable 6).

**Figure 2.**
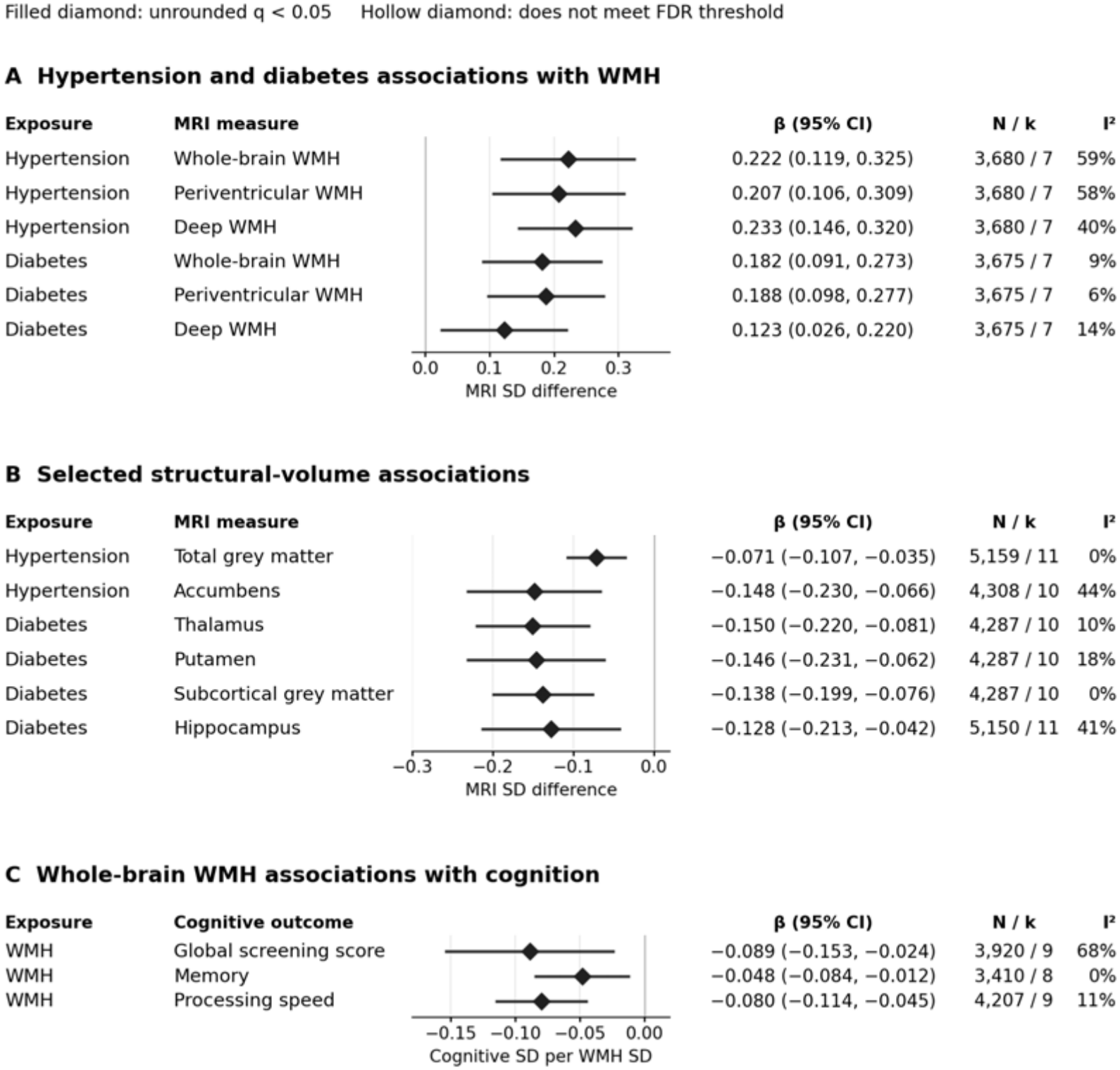
Pooled Associations of Hypertension, Diabetes, Neuroimaging Measures, and Cognition. A, all six hypertension/diabetes associations with whole-brain, periventricular, and deep WMH, selected by clinical theme rather than statistical significance. B, the six hypertension/diabetes–structural-volume associations meeting the original primary FDR threshold. C, all three whole-brain WMH associations with the emphasised cognitive outcomes. Screening-based global cognition is distinguished from the three-domain composite used in group profiles. Diamonds show pooled estimates and horizontal lines show 95% CIs; filled diamonds meet unrounded q < 0.05 and hollow diamonds do not. The figure uses no colour coding. All estimates are primary results (eTables 6 and 14) within their original analysis families. Models adjust for age, sex and education (education omitted when it is the exposure), and for intracranial volume in WMH and structural-volume models. A and B show MRI SD differences for the presence versus absence of each risk factor; C shows cognitive SD differences per WMH SD. N is the model-specific participant count, k the contributing cohort count, and I² between-cohort heterogeneity, rounded directly from full precision to whole percentages. WMH models exclude the 13 CU-RISK measurements that failed quality control. Complete primary results are in eTables 6 and 14, and risk–cognition associations in eTable 7; secondary-exposure and wider brain–cognition displays are retained in eFigure 6. The diabetes–lacune-presence odds ratio and lacune-count rate ratio are in eTable 6 and are not plotted on an SD axis.

In secondary analyses of continuous exposures, each 10 mm Hg higher systolic or diastolic pressure was associated with greater whole-brain, periventricular and deep WMH (whole-brain WMH, 0.051 SD [95% CI, 0.034–0.067] and 0.067 SD [95% CI, 0.036–0.099] per 10 mm Hg; FDR q < 0.001). Each estimate is comparable to the WMH difference associated with about 1.0 and 1.4 additional years of age (pressure slope divided by age slope in the same models; eTable 25).

In the primary analyses, diabetes was associated with lacune presence (odds ratio, 1.48; 95% CI, 1.16–1.89; 4638 participants, 8 cohorts; q = 0.035) and lacune count (rate ratio, 1.56; 95% CI, 1.23–1.98; 4367 participants, 7 cohorts; q = 0.007; eTable 6), the only primary associations with PVS or lacunes. Current smoking was associated with lacune presence only before correction (odds ratio, 1.81; 95% CI, 1.19–2.76; q = 0.071). In secondary analyses, higher diastolic pressure was associated with centrum-semiovale and total PVS counts (rate ratios per 10 mm Hg, 1.12 [95% CI, 1.04–1.20] and 1.06 [95% CI, 1.02–1.10]; 7 cohorts; q = 0.034). Overall, 10 of the 60 secondary tests met the FDR threshold (eTable 25).

#### 3.2.2 Vascular risk and other brain structural measures

Diabetes was associated with smaller volumes of the putamen (−0.146 SD), thalamus (−0.150 SD), subcortical grey matter and hippocampus, and hypertension with smaller accumbens and total grey-matter volumes (Figure 2B; joint multivariate tests of the deep grey-matter nuclei in eFigure 2). APOE ε4 carriage was associated with smaller hippocampal volume, each year of education with larger total grey-matter, hippocampal and amygdala volumes, and higher BMI with larger amygdala volume (0.015 SD per kg/m²; q = 0.002) but with no other MRI measure (eTable 6).

#### 3.2.3 Brain–cognition associations

WMH showed the clearest association with cognition. Greater whole-brain WMH was associated with lower processing speed (β, −0.080 SD per SD of WMH; 95% CI, −0.114 to −0.045; 4207 participants, 9 cohorts), memory and screening-based global cognition (all estimates in Figure 2C). Higher lacune counts were associated with lower screening-based global cognition (β, −0.114 SD per lacune; 95% CI, −0.211 to −0.017; 3867 participants, 8 cohorts) and memory. Larger hippocampal and grey-matter volumes were associated with higher global cognition, memory and processing speed. Twenty-one of the 39 main comparisons met the FDR threshold (eTable 14); none of the 9 PVS comparisons did. Indirect pathways through WMH were specified but could not be estimated with complete results and are not reported (eMethods 6).

### 3.3 Ethnoracial differences in vascular risk, neuroimaging markers, and cognition

#### 3.3.1 Vascular risk

Model-based, cohort-adjusted diabetes prevalence (marginal estimates adjusted for age and sex with equal cohort weights; Methods) was 39.5% in South Asian, 17.4% in White and 16.1% in East Asian participants (Table 2A; Figure 3A; omnibus q < 0.001), whereas hypertension prevalence did not differ (q = 0.44). South Asian participants had a BMI similar to that of White participants (26.13 vs 26.43 kg/m²; q = 0.59) and more years of education than White or East Asian participants (11.73 vs 10.53 and 10.54 years; q ≤ 0.005). Higher average BMI or fewer years of education therefore did not explain the higher diabetes prevalence in these data. High cholesterol prevalence was lowest in East Asian participants (38.9% vs 52.4% White and 58.4% South Asian; omnibus q < 0.001). East Asian and White participants did not differ in diabetes or hypertension (q ≥ 0.26; eTable 18; eFigure 3).

**Figure 3.**
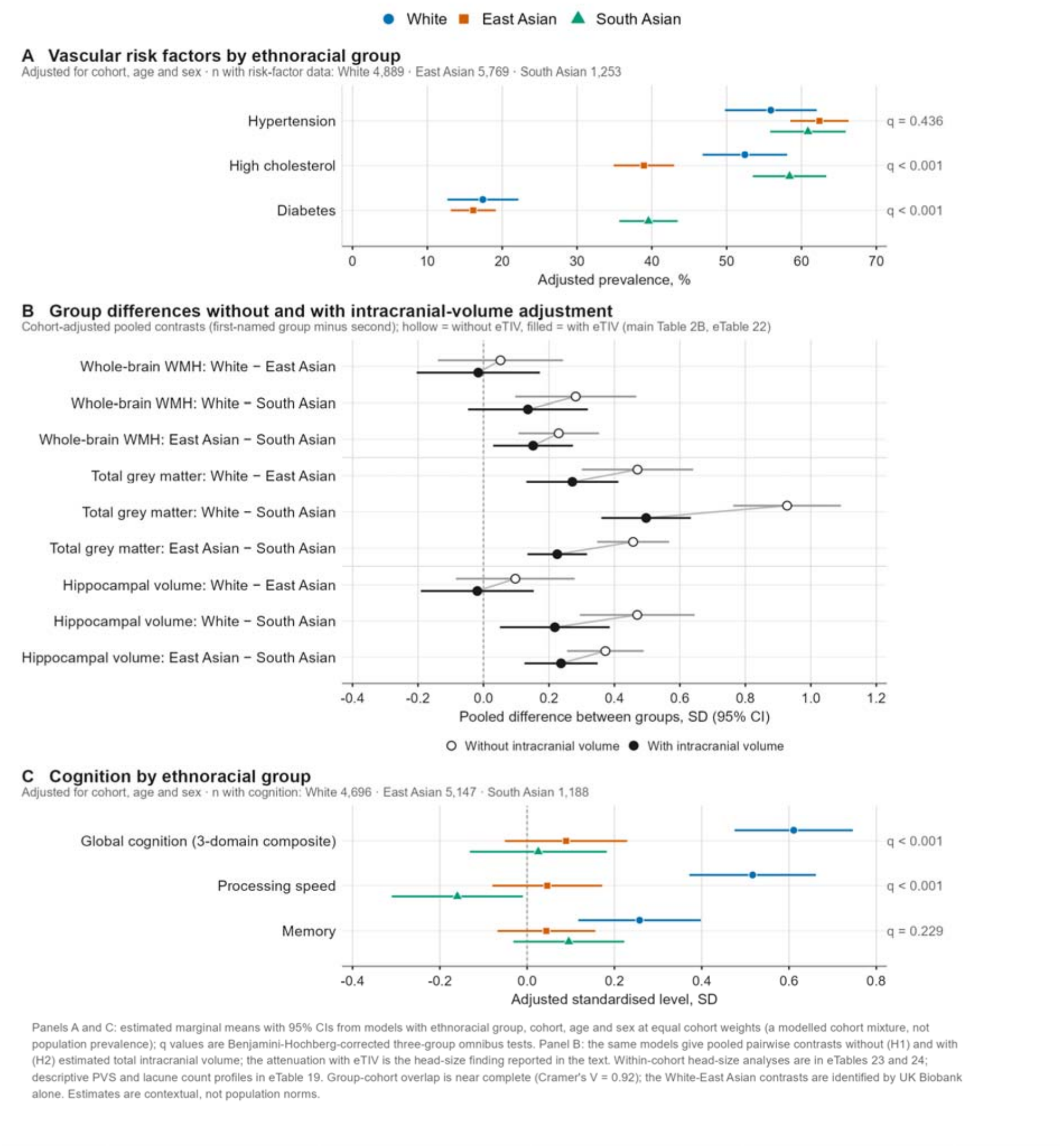
Vascular Risk, Head-Size-Adjusted Brain Differences, and Cognition by Ethnoracial Group. A, adjusted prevalence of selected vascular risk factors. B, pooled group differences in whole-brain WMH, total grey matter, and hippocampal volume without (hollow) and with (filled) estimated total intracranial volume (eTIV); the values are those of Table 2B. C, cognition (the 3-domain composite, processing speed, and memory). Points and bars show model-derived levels or differences and 95% CIs. In panels A and C, colours and symbols identify groups (White, blue circles; East Asian, orange squares; South Asian, green triangles); in panel B, hollow grey circles show estimates without eTIV and filled black circles estimates with eTIV. Prevalence, cognition, and the panel B models include ethnoracial group, cohort, age, and sex with equal cohort weights; they describe a modelled cohort mixture rather than population prevalence. Omnibus q values (panels A and C) are false discovery rate corrected three-group tests (eTable 15). Descriptive PVS and lacune count profiles, periventricular and deep WMH, and the remaining structural measures are in eTables 16 and 19; within-cohort head-size analyses on identical participants are in eTables 23 and 24. The White–East Asian contrasts are identified by UK Biobank alone. Sample annotations describe measure availability; exact model-specific support is reported in the tables.

**Table 2.** Cross-Cohort Adjusted Profiles of Vascular Risk, Brain Markers, and Cognition; Group Contrasts Without and With Intracranial-Volume Adjustment; and Within-Cohort Comparisons of Vascular Risk and WMH.

| **A. Cross-cohort adjusted group profiles (without intracranial-volume adjustment)** |  |  |  |  |  |  |
| **Measure** | **White** | **East Asian** | **South Asian** | **Omnibus q** |  |  |
|---|---|---|---|---|---|---|
| Diabetes, % | 17.4 (12.7 to 22.2); k = 5 | 16.1 (13.1 to 19.1); k = 8 | 39.5 (35.6 to 43.5); k = 4 | <0.001 |  |  |
| Hypertension, % | 55.9 (49.8 to 62.0); k = 5 | 62.4 (58.5 to 66.3); k = 8 | 60.9 (55.8 to 65.9); k = 4 | 0.437 |  |  |
| High cholesterol, % | 52.4 (46.8 to 58.1); k = 5 | 38.9 (34.9 to 43.0); k = 7 | 58.4 (53.5 to 63.3); k = 4 | <0.001 |  |  |
| Body mass index, kg/m<sup>2</sup> | 26.43 (25.94 to 26.92); k = 5 | 24.10 (23.59 to 24.61); k = 5 | 26.13 (25.49 to 26.77); k = 3 | <0.001 |  |  |
| Education, y | 10.53 (10.01 to 11.04); k = 5 | 10.54 (10.21 to 10.86); k = 9 | 11.73 (11.31 to 12.16); k = 4 | <0.001 |  |  |
| Whole-brain WMH, SD | 0.050 (−0.070 to 0.171); k = 4 | −0.002 (−0.086 to 0.083); k = 7 | −0.231 (−0.343 to −0.119); k = 3 | <0.001 |  |  |
| Basal-ganglia PVS, mean count | 1.112 (0.951 to 1.301); k = 4 | 1.242 (1.055 to 1.461); k = 4 | 0.997 (0.791 to 1.257); k = 2 | 0.672 |  |  |
| Centrum-semiovale PVS, mean count | 0.440 (0.325 to 0.596); k = 4 | 0.403 (0.292 to 0.555); k = 4 | 0.722 (0.483 to 1.079); k = 2 | 0.288 |  |  |
| Lacunes, mean count | 0.070 (0.040 to 0.123); k = 4 | 0.103 (0.066 to 0.159); k = 5 | 0.096 (0.059 to 0.156); k = 3 | 0.902 |  |  |
| Any lacune, % | 6.4 (3.1 to 9.7); k = 4 | 9.6 (6.8 to 12.4); k = 5 | 7.2 (3.9 to 10.6); k = 3 | 0.672 |  |  |
| Total grey matter, SD | 0.377 (0.262 to 0.491); k = 5 | −0.094 (−0.170 to −0.018); k = 9 | −0.551 (−0.648 to −0.453); k = 4 | <0.001 |  |  |
| Hippocampal volume, SD | 0.089 (−0.028 to 0.207); k = 5 | −0.008 (−0.095 to 0.079); k = 8 | −0.380 (−0.485 to −0.276); k = 4 | <0.001 |  |  |
| Cortical thickness, SD | 0.053 (−0.073 to 0.179); k = 5 | −0.159 (−0.272 to −0.046); k = 7 | 0.029 (−0.125 to 0.182); k = 3 | 0.129 |  |  |
| Brain parenchymal fraction, SD | −0.360 (−0.487 to −0.234); k = 5 | 0.039 (−0.045 to 0.123); k = 9 | 0.221 (0.114 to 0.329); k = 4 | <0.001 |  |  |
| Processing speed, SD | 0.517 (0.372 to 0.662); k = 5 | 0.046 (−0.080 to 0.172); k = 7 | −0.160 (−0.310 to −0.010); k = 3 | <0.001 |  |  |
| Memory, SD | 0.258 (0.117 to 0.398); k = 5 | 0.044 (−0.068 to 0.156); k = 7 | 0.095 (−0.032 to 0.222); k = 4 | 0.229 |  |  |
| Global cognition (3-domain composite), SD | 0.611 (0.475 to 0.746); k = 5 | 0.089 (−0.051 to 0.229); k = 5 | 0.026 (−0.131 to 0.183); k = 3 | <0.001 |  |  |
| **B. Pooled group contrasts without (H1) and with (H2) estimated total intracranial volume** |  |  |  |  |  |  |
| **Outcome** | **Contrast** | **Without eTIV (H1), SD (95% CI)** | **With eTIV (H2), SD (95% CI)** |  |  |  |
| Whole-brain WMH | White − East Asian | 0.052 (−0.139 to 0.243) | −0.016 (−0.204 to 0.172) |  |  |  |
| Whole-brain WMH | White − South Asian | 0.282 (0.097 to 0.466) | 0.136 (−0.047 to 0.319) |  |  |  |
| **Outcome** | **Contrast** | **Without eTIV (H1), SD (95% CI)** | **With eTIV (H2), SD (95% CI)** |  |  |  |
| Whole-brain WMH | East Asian − South Asian | 0.230 (0.106 to 0.353) | 0.152 (0.030 to 0.273) |  |  |  |
| Total grey matter | White − East Asian | 0.470 (0.300 to 0.641) | 0.272 (0.131 to 0.412) |  |  |  |
| Total grey matter | White − South Asian | 0.928 (0.763 to 1.092) | 0.497 (0.360 to 0.633) |  |  |  |
| Total grey matter | East Asian − South Asian | 0.457 (0.347 to 0.567) | 0.225 (0.134 to 0.316) |  |  |  |
| Hippocampal volume | White − East Asian | 0.097 (−0.084 to 0.279) | −0.019 (−0.191 to 0.154) |  |  |  |
| Hippocampal volume | White − South Asian | 0.470 (0.295 to 0.645) | 0.218 (0.050 to 0.386) |  |  |  |
| Hippocampal volume | East Asian − South Asian | 0.372 (0.255 to 0.489) | 0.237 (0.125 to 0.349) |  |  |  |
| **C. Within-cohort comparisons and single-group descriptive context** |  |  |  |  |  |  |
| **Cohort, group** | **n** | **Age, mean y / female, %** | **BMI, kg/m<sup>2</sup> / SBP, mm Hg** | **Diabetes, n/N (%)** | **Hypertension, %** | **Whole-brain WMH vs reference, SD (95% CI)** |
| UK Biobank, White (reference) | 181 | 64.7 / 53.0 | 26.2 / 141.3 | 10/181 (5.5) | 51.4 | 0 (reference) |
| UK Biobank, South Asian | 181 | 64.2 / 53.0 | 26.0 / 139.2 | 44/181 (24.3) | 55.2 | -0.224 (-0.412 to -0.036); *P* = 0.02 |
| UK Biobank, Chinese | 131 | 60.8 / 61.1 | 24.0 / 138.0 | 10/131 (7.6) | 55.0 | -0.064 (-0.272 to 0.145); *P* = 0.55 |
| UK Biobank, Black (descriptive) | 181 | 62.8 / 53.0 | 28.5 / 139.7 | 31/181 (17.1) | 61.9 | 0.152 (-0.037 to 0.341); *P* = 0.11 |
| EDIS, Chinese (reference) | 300 | 70.5 / 52.0 | - / - | 77/300 (25.7) | 79.3 | 0 (reference) |
| EDIS, Indian (South Asian) | 334 | 69.1 / 47.9 | - / - | 169/334 (50.6) | 75.4 | -0.340 (-0.499 to -0.181); *P* < 0.001 |
| EDIS, Malay (Southeast Asian) | 323 | 71.1 / 55.4 | - / - | 111/323 (34.4) | 87.6 | 0.096 (-0.060 to 0.252); *P* = 0.23 |
| MYNAH, South Asian (single group) | 721 | 62.4 / 43.4 | 26.6 / 136.3 | 341/721 (47.3) | 61.9 | - |

Panel A reports estimated marginal means (95% CI) from models with ethnoracial group, cohort, age, and sex and equal cohort weighting (eTable 16). Prevalences describe the modelled cohort mixture, not population prevalence; WMH, volumes, thickness, and cognition are in within-cohort SD units without intracranial-volume adjustment. Omnibus q is the FDR-corrected three-group test (eTable 15). PVS and lacune rows are expected counts per participant (negative-binomial models) and a prevalence (linear-probability model) with the same terms and weights; their omnibus q is corrected as a separate family of 7 PVS and lacune outcomes (eTable 15), outside the primary profile family (count contrasts without a cohort term: eTables 19 and 33). Periventricular and deep WMH, count profiles without a cohort term (models with age, sex, and education), and the Black and Southeast Asian profiles are in eTables 16 and 19; model specifications are in eTable 17. Panel B reports pooled cohort-adjusted pairwise contrasts (first-named group minus second) from the same models without (H1) and with (H2) estimated total intracranial volume (eTable 22); within-cohort head-size analyses on identical participants are in eTables 23 and 24. Panel C reports observed counts and means and age- and sex-adjusted within-cohort WMH comparisons. MYNAH provides single-group context and no WMH; EDIS did not provide BMI or measured blood pressure. Abbreviations: BMI, body mass index; PVS, perivascular spaces; eTIV, estimated total intracranial volume; FDR, false discovery rate; k, contributing cohorts; SBP, systolic blood pressure; WMH, white matter hyperintensities.

#### 3.3.2 WMH and head size

Without head-size adjustment, South Asian participants had lower adjusted whole-brain WMH than White (−0.282 SD; 95% CI, −0.466 to −0.097) and East Asian participants (−0.230 SD; 95% CI, −0.353 to −0.106; Table 2A; Figure 3B). Deep WMH did not differ (q = 0.59), and East Asian and White participants did not differ (q ≥ 0.26). Adding eTIV attenuated the pooled contrasts to −0.136 SD (95% CI, −0.319 to 0.047) and −0.152 SD (95% CI, −0.273 to −0.030) (Table 2B; eTable 22). Within cohorts, on identical participants adjusted for age, sex and education, eTIV reduced the White-minus-South Asian contrast from 0.21 to 0.00 SD (95% CI, −0.21 to 0.20) in UK Biobank and the East Asian-minus-South Asian contrast from 0.22 to 0.05 SD (95% CI, −0.10 to 0.20) in EDIS (eTable 24; eFigures 4 and 5). Descriptive PVS and lacune counts did not differ across the primary groups (omnibus q ≥ 0.25; eTables 19 and 33), nor did cohort-adjusted PVS and lacune levels (omnibus q ≥ 0.28; Table 2A; eTable 15).

#### 3.3.3 Brain structure and cognition

Total grey-matter volume was lower in East Asian (−0.470 SD) and South Asian participants (−0.928 SD) than in White participants, and hippocampal volume was lower in South Asian participants (−0.470 SD vs White; all q < 0.001; Table 2A; Figure 3B). With eTIV these contrasts roughly halved (−0.272, −0.497 and −0.218 SD; Table 2B; eTables 21 and 22). Cortical thickness did not differ (q = 0.13), and brain parenchymal fraction was higher in both Asian groups (q < 0.001), so much of the volume difference reflects head size. These are cross-sectional differences in level, not evidence of atrophy. The White–East Asian contrasts are identified by UK Biobank alone, the only cohort containing both groups (eTable 20). Processing speed, executive function and the 3-domain composite were higher in White participants (q < 0.001), whereas memory and language did not differ (Table 2A; eTable 15). Because instruments differed and scores were standardised within cohort (eTable 12), these cognitive contrasts have limited comparability and should not be read as clinical differences.

#### 3.3.4 Black and Southeast Asian participants

In the expanded pairwise family (eTable 18), Black participants (UK Biobank) had higher diabetes and hypertension prevalence than White participants and higher diabetes prevalence than East Asian participants. Southeast Asian participants (EDIS and SLAS) had higher hypertension prevalence than White participants and higher diabetes prevalence than East Asian participants (q ≤ 0.03). Neither group’s whole-brain WMH differed from that of White or East Asian participants (q > 0.12), and both had greater WMH than South Asian participants (q < 0.001). With cohort adjustment, Southeast Asian participants also had more lacunes than East Asian (rate ratio, East Asian/Southeast Asian, 0.63; 95% CI, 0.41–0.95) and South Asian participants (0.59; 95% CI, 0.38–0.91), a descriptive comparison outside the FDR families (eTables 16 and 19). Each of these contrasts rests on 1 or 2 cohorts and is reported as context.

#### 3.3.5 Within-cohort comparisons

Within-cohort comparisons provided context rather than independent replication (Table 2C): in UK Biobank, diabetes was recorded in 44 of 181 South Asian and 10 of 181 White participants (adjusted odds ratio, 6.43; 95% CI, 3.01–13.77), and in EDIS in 169 of 334 Indian and 77 of 300 Chinese participants.

### 3.4 Secondary and sensitivity findings

Hypertension–WMH slopes were 0.250, 0.205 and 0.227 SD and diabetes–WMH slopes 0.263, 0.126 and 0.198 SD in White, East Asian and South Asian participants, all with 95% CIs excluding zero (interaction P = 0.77 and 0.41; eTable 26; eFigure 1); nonsignificant interactions do not establish that the slopes are equal. Sex did not consistently modify the primary associations (0 of 163 interaction tests met the pooled FDR threshold; eTable 30). Education-stratified WMH contrasts and ethnoracial-group-protected harmonisation are reported in eTables 28 and 31.

Socioeconomic adjustment changed the estimates little. Within cohorts, adjusting for household income band (UK Biobank) or years of education (EDIS) changed the 2 principal South Asian WMH contrasts by +5% and −7% (eTable 27). Across cohorts, adding household income or occupation, recorded in 8 cohorts, did not reverse the direction of any of the 54 FDR-significant associations (median change in the estimate, 3.2% with income and 2.6% with occupation). The vascular risk factor associations changed by at most 7%, and the associations of education with hippocampal and amygdala volume were attenuated by up to 30% (eTable 32).

## 4 DISCUSSION

Vascular-risk, neuroimaging and cognitive profiles differed across ethnoracial groups, and vascular risk factors were associated with CSVD in marker-specific ways, with WMH and lacunes associated with both vascular risk and cognition. WMH was associated with most vascular factors, most consistently hypertension and diabetes, and was greater with each 10 mm Hg higher blood pressure, consistent with previous findings across the full blood-pressure range [50]. Lacunes were associated with diabetes, and PVS counts with diastolic pressure. Diabetes was also associated with smaller thalamic, putamen and hippocampal volumes.

The ethnoracial differences did not follow a common pattern. South Asian participants had much higher diabetes prevalence than White or East Asian participants. Conversely, the South Asian participants had lower, rather than higher, WMH, though this difference attenuated once intracranial volume was taken into account. The hypertension–WMH and diabetes–WMH associations were present within each main group and showed little evidence of modification by ethnoracial group or sex (eTables 26 and 30). In these analytic samples, group differences in vascular-risk burden therefore did not correspond to group differences in WMH, although the groups came largely from different cohorts with different measures and MRI pipelines. These results argue against treating CSVD markers as interchangeable. WMH, lacunes and PVS are defined and measured differently and probably reflect partly different pathology: WMH, white matter injury that can disrupt connectivity; PVS, impaired perivascular fluid drainage, which may be influenced by sleep [51]. Basal-ganglia PVS are more strongly associated with hypertensive arteriopathy and centrum-semiovale PVS with cerebral amyloid angiopathy [1–4], and risk-factor relationships here also differed by marker. Diabetes was the only primary factor associated with lacunes. Diastolic pressure was associated with centrum-semiovale and total rather than basal-ganglia PVS counts, a regional pattern that needs replication before it is interpreted. The findings support retaining marker-specific information, but whether combined measures add value for particular outcomes requires evaluation [4,44].

The PVS and lacune results rest on smaller event counts, unequal cohort coverage and different rating exercises, so nonsignificant results do not exclude clinically relevant pathology [1,3]. Interrater agreement for lacunes was only fair in the seven-cohort exercise (κ, 0.32) but substantial in UK Biobank (κ, 0.72), EDIS lacunes were rated by the cohort outside both exercises, and summed counts may include the same lesion twice (eMethods 4). Rating error unrelated to diabetes would tend to bias the diabetes–lacune association towards the null, but it still needs replication. The absence of a PVS–cognition association here is consistent with a previous 5-study meta-analysis, overlapping EDIS and CU-RISK, that also found no association with global cognition [14].

The WMH–cognition association extends the earlier COSMIC analysis, although overlapping participants preclude a claim of independent replication [17,18]. WMH was associated with lower global screening, memory and processing-speed scores (−0.089, −0.048 and −0.080 SD per SD), and each additional lacune with lower global screening and memory scores (−0.114 and −0.095 SD); we did not test whether these estimates differed. The processing-speed association is consistent with the profile emphasised in diagnostic guidance for vascular cognitive impairment [49], supporting multidomain rather than amnestic-only assessment. Its wider and more precise measurement partly explains why WMH associations were the most consistent. Whether WMH mediates risk–cognition associations could not be estimated (eMethods 6). Higher diabetes prevalence at lower BMI in South Asian populations is well documented, and screening guidance already applies a lower BMI threshold in Asian populations [52–54]; consistent with this, South Asian participants had markedly higher diabetes prevalence at a BMI similar to that of White participants and with more education. BMI is therefore not an equivalent risk measure across groups. Black and Southeast Asian participants also had higher diabetes or hypertension prevalence than White or East Asian participants (1 or 2 cohorts each). All of these are cohort-adjusted group averages, not population estimates [4,9–11,55]. A lower average WMH in a group with substantial vascular risk does not indicate lower vascular risk for its members.

Socioeconomic exposures relate to brain structure, WMH and cognition [56,57], and adjusting the 2 principal within-cohort South Asian WMH contrasts for household income (UK Biobank) or education (EDIS) changed them by only +5% and −7%. Adding household income or occupation in the 8 cohorts that recorded them did not reverse the direction of any FDR-significant association (eTable 32). Because these measures differed across cohorts and were incomplete, residual social and life-course explanations remain plausible.

Head size was the clearest contributor to the WMH difference. Intracranial-volume adjustment reduced the lower WMH of South Asian participants from −0.28 and −0.23 SD to −0.14 and −0.15 SD in pooled analyses, and from 0.21 to 0.00 SD (UK Biobank) and from 0.22 to 0.05 SD (EDIS) within cohorts on identical participants. The Southall and Brent Revisited (SABRE) study similarly found no overall South Asian–European WMH difference after head-size adjustment [58]. Because head size differs systematically across groups, between-group comparisons of WMH or regional volumes should be head-size adjusted. Intracranial volume is itself estimated imprecisely and with different pipelines across cohorts, so the size of this attenuation is uncertain.

The design limits what these group differences mean. Group, cohort, country, recruitment, risk-factor ascertainment and MRI pipeline are partly confounded, not every cohort contributed to every analysis, and each broad group combines people of different national origins, cultures and migration histories (eg, Swedish, Greek, Australian and British participants in the White group). We therefore cannot separate ethnoracial group from cohort differences in design, recruitment, MRI methods, health-care access, socioeconomic conditions, diet, environment or culture. Among other multiethnic cohorts, the Healthy Life in an Urban Setting (HELIUS) study related earlier cardiovascular risk to later neuroimaging [59], and in MESA cardiovascular and socioeconomic adjustment attenuated Black–White differences in white matter injury [60]. The group differences here describe discordant profiles in these samples, not biological differences between groups.

Diabetes was associated with smaller volumes beyond the deep grey nuclei, including the hippocampus, consistent with ARIC-NCS [61]. Memory-clinic studies have reported that diabetes and WMH interact in relation to cognitive decline, dementia and non-Alzheimer brain atrophy [62,63]; we did not test such interactions, so those findings are not directly comparable with our pooled associations. Diabetes-related brain differences may not be captured by any single CSVD marker, so limited WMH does not imply limited diabetes-related brain vulnerability. The ethnoracial volume differences, which reversed when expressed as a fraction of intracranial volume, are best read as differences in head and brain size. Marker estimates require direct evaluation before they are combined into one severity ranking [7,12,13], given differences in measurement and reproducibility across processing methods [55].

Existing guidance already recommends vascular-risk assessment when WMH are identified [64,65], so WMH can prompt investigation of hypertension, diabetes and other modifiable risks. However, a modest imaging burden, in an individual or a population group, is not evidence of low vascular risk. Risk–WMH slopes showed little evidence of modification across groups with very different risk prevalence, so conventional vascular-risk control may apply across groups, although nonsignificant interactions do not establish equivalence. Hypertension guidance already counts prevention of cognitive decline among treatment goals [66].

Group cognitive contrasts reflect differences in language, education, testing and recruitment as well as any true differences [19,67], and years of education do not capture educational quality [68]. Screening thresholds depend on independent evidence [69], and treatment recommendations require randomised evidence [1–3], which exists for blood-pressure lowering (less white-matter-lesion progression; fewer dementia events) [70,71] but not for intensive glucose lowering (no cognitive benefit) [72], so the diabetes associations do not justify intensive glycaemic treatment. By contrast, the association of higher blood pressure with greater WMH aligns with the randomised evidence for blood-pressure lowering.

### 4.1 Strengths and limitations

Strengths include individual-participant data on 12,752 participants from 14 international cohorts with substantial East Asian, South Asian and White representation; several separately interpretable CSVD and structural measures with harmonised cognition; within-cohort estimation before pooling, with FDR correction, complete primary results and model-specific sample sizes; and explicit evaluation of group–cohort overlap, head size, socioeconomic measures, sex and harmonisation choices.

There were several limitations. The study was cross-sectional, so it cannot establish temporal order, causality, prognosis, mediation or treatment effects. Ethnoracial group was closely tied to cohort: only UK Biobank contained both White and Asian participants, Black and Southeast Asian participants came from 1 and 2 cohorts, and country of birth and migration history were not harmonised. The broad categories group together many ancestries, ethnicities and cultures and are therefore over-generalisations, and in some cohorts the recorded category may reflect the recruited source population rather than individual self-report (eTable 1). Harmonisation of risk factors, MRI measures and cognition cannot establish measurement equivalence across cohorts. Marker availability was uneven, and lacune and PVS event counts were smaller and their estimates imprecise, and 8 lacune-count models (7 KLOSCAD, 1 CU-RISK) with fitting warnings were excluded. Treatment histories and socioeconomic measures beyond education were not recorded consistently across cohorts, and analyses with incomplete results were not used (eMethods 6) [6,12,19,55]. Healthy-volunteer selection in UK Biobank, and selection into imaging in all cohorts, can affect observed associations as well as the observed prevalence of vascular risk factors [73–75].

## 5 CONCLUSIONS

Vascular risk factors relate differently to individual CSVD markers, and WMH is the marker most closely linked with both vascular risk and cognition, so CSVD markers should not be treated as interchangeable. Vascular risk was associated with WMH within each main ethnoracial group, yet group differences in vascular-risk burden need not be mirrored in neuroimaging burden when groups come from different cohorts, and between-group comparisons of WMH and brain volumes require head-size adjustment. A modest imaging burden, in an individual or a group, does not indicate low vascular risk; neuroimaging complements, but does not replace, vascular-risk assessment. Longitudinal and interventional studies in diverse populations are needed before these findings are used for prognosis or population-specific treatment.

## Data Availability

Participant-level data are governed by the contributing cohorts and their applicable data-access agreements and are not publicly distributable from this manuscript. Researchers can apply for COSMIC data through Dementias Platform Australia (https://portal.dementiasplatform.com.au/data-application), subject to cohort approvals and data-sharing agreements. Access to other source cohorts, including UK Biobank, follows their own approval procedures. Analysis code, which contains no participant data, is available from the corresponding author on reasonable request.

## DECLARATIONS

## Author contributions (CRediT)

Nikita K. Husein: conceptualisation, methodology, data curation, formal analysis, visualisation, writing – original draft. Mai P. Ho and Keshuo Lin: methodology and data curation (neuroimaging harmonisation), writing – review and editing. Darren M. Lipnicki: project administration, data curation, writing – review and editing. David K. E. Chan: methodology (statistical analysis), writing – review and editing. Jiyang Jiang: software and methodology (WMH quantification), writing – review and editing. Cohort coauthors: resources, investigation and data curation for their cohorts, writing – review and editing. Perminder S. Sachdev and Wei Wen: conceptualisation, supervision, funding acquisition, writing – review and editing. All authors approved the final manuscript.

## Disclosures (conflicts of interest)

Jen-Hau Chen, Yen-Ching Chen and Te-Hsuan Huang declare no conflicts of interest. Ashwati Vipin, Gurveen Kaur Sandhu, Nagaendran Kandiah, Bonnie Yin Ka Lam, Nicole Kochan, Katya Numbers, Roger Ho and Ling Yue declare no conflicts of interest. Kaarin Anstey reports grant funding from the NHMRC, MRFF, ARC and Wellcome Trust and one speaker fee from Eli Lilly in 2024, and declares no other financial or other conflicts of interest. Nikolaos Scarmeas reports funding to his institution from Novo Nordisk and Bristol Myers Squibb as local principal investigator of recruiting sites for multinational phase III treatment trials in Alzheimer’s disease, from European Union Horizon projects (co-investigator) and from the Hellenic Foundation for Research and Innovation (principal investigator), and personal payments for Data Safety Monitoring Board service (PRInnovation GmbH, PRimus AD study; chair, NIH-funded study at Albert Einstein College of Medicine), and declares no other conflicts of interest. Ruth Peters reports research funding from the NHMRC and MRFF and declares no conflicts of interest related to this work. The remaining authors declare no conflicts of interest.

## Funding

This work was supported by the National Institutes of Health [grant number R01AG057531, COSMIC]. The TIGER study was supported by the Ministry of Science and Technology in Taiwan (grant numbers: 100-2314-B-002-103, 101-2314-B-002-126-MY3, 103-2314-B-002-033-MY3, 104-2314-B-002-038-MY3, 107-2314-B-002-186-MY3, 107-2314-B-002-230, 108-2314-B-002-128-MY2, 110-2314-B-002-068, 110-2314-B-002-129-MY3, 111-2314-B-002-090-MY3, 113-2314-B-002-188-MY3, 113-2621-M-002-020 and 114-2314-B-002-062-MY3). The ALBION study was supported by the Hellenic Foundation for Research and Technology (OSCOFAI; 16472); the National Network for Research of Neurodegenerative Diseases on the basis of Medical Precision (grant 2018 E01300001), funded by the General Secretariat of Research and Innovation (GSRI); and Brain Precision (TAEDR-0535850), funded by the GSRI through funds provided by the European Union (Next Generation EU) to the National Recovery and Resilience Plan. BIOCIS received funding support from the Strategic Academic Initiative grant (SP1CLNT900-NTU-A630-PJ-03INP001400A630) from the Lee Kong Chian School of Medicine, Nanyang Technological University, Singapore; the National Medical Research Council, Singapore, under its Clinician Scientist Award (MOH-CSAINV18nov-0007) and Clinician Scientist Award – Senior Investigator (MOH-001629); a Ministry of Education Start-up Grant; Ministry of Education Academic Research Fund Tier 1 (RT02/21); and a Ministry of Education Science of Learning grant (MOESOL2022-0002). CLAS was supported by the China Ministry of Science and Technology (2009BA177B03). The Gothenburg H70 Birth Cohort study was financed by Swedish governmental funding of clinical research (ALF), the Swedish Research Council (11267, 2005-8460, 2007-7462, 2012-5041, 2015-02830, 2019-01096, 2022-00882, 2013-8717, NEAR 2017-00639, 2021-00178), the Swedish Research Council for Health, Working Life and Welfare (2013-1202, 2018-00471, AGECAP 2013-2300, 2013-2496, 2018-00471), Konung Gustaf V:s och Drottning Victorias Frimurarestiftelse, Hjärnfonden (FO2014-0207, FO2016-0214, FO2018-0214, FO2019-0163, FO2020-0235, FO2021-0213, FO2024-0341), Alzheimerfonden (AF-554461, AF-647651, AF-743701, AF-844671, AF-930868, AF-940139, AF-968441, AF-980935, AF-1012063, AF-1032314), Eivind och Elsa K:son Sylvans stiftelse, and Ann-Louise och Sven-Erik Beiglers stiftelse. KLOSCAD was supported by a grant from the Korean Health Technology R&D Project, Ministry of Health and Welfare, Republic of Korea [grant no. HI09C1379 (A092077)] and the Research of Korea Centres for Disease Control and Prevention (grant no. 2020-ER6201-01). The Sydney Memory and Ageing Study has been funded by three National Health and Medical Research Council (NHMRC) Program Grants (ID350833, ID568969 and APP1093083). The PATH Through Life project was supported by NHMRC grants 973302, 179805, 418039, 1002160, 157125 and 35083. SLAS was supported by the National Cohort Office and Ministry of Health, Singapore (A80026800000).

## Role of the funding source

The funders had no role in study design; in the collection, analysis, and interpretation of data; in the writing of the report; or in the decision to submit the article for publication. The content is solely the responsibility of the authors and does not necessarily represent the official views of the National Institutes of Health.

## Data availability statement

Participant-level data are governed by the contributing cohorts and their applicable data-access agreements and are not publicly distributable from this manuscript. Data from COSMIC studies were provided on the understanding and proviso that the relevant study leaders be contacted for further use of their data and additional formal data sharing agreements be made. Researchers can apply to use COSMIC data via Dementias Platform Australia (DPAU): https://portal.dementiasplatform.com.au/data-application

Access to data from additional cohorts, including UK Biobank, must follow the relevant source cohort’s approval and access procedures. Only deidentified data are released for approved purposes. Analysis code for the harmonisation and two-stage meta-analysis, including the cohort-specific variable coding rules, is available from the corresponding author on reasonable request; it contains no participant data.

## Acknowledgments

Sydney Memory and Ageing Study: we thank the participants and their informants for their time and generosity. Generative artificial intelligence tools (ChatGPT/Codex, OpenAI; Claude, Anthropic) were used under the authors’ direction to assist with analysis-code development and checking, rendering figures from computed estimates, and editing and formatting the manuscript; the authors specified the analyses, reviewed all code, outputs, and text, and take full responsibility for the content.

The head of COSMIC is Perminder S. Sachdev, and the study coordinator is Darren M. Lipnicki. The research scientific committee leads the scientific agenda of COSMIC and provides ongoing support and governance; it comprises member study leaders. The COSMIC research scientific committee and additional principal investigators are listed at https://cheba.unsw.edu.au/consortia/cosmic/scientific-committee.

## Consent statement

All contributing cohorts obtained approval from their institutional or national research ethics committees and written informed consent from participants (or an applicable waiver or proxy consent), as summarised by cohort in eTable 1; the COSMIC protocol was approved by the University of New South Wales Human Research Ethics Committee (HC220222). The study was conducted in accordance with the Declaration of Helsinki. No participants were newly recruited or contacted for this secondary analysis.

## Abbreviations

BMI: body mass index
CI: confidence interval
COSMIC: Cohort Studies of Memory in an International Consortium
CSVD: cerebral small vessel disease
eTIV: estimated total intracranial volume
FDR: false discovery rate
MRI: magnetic resonance imaging
PVS: perivascular spaces
SD: standard deviation
VCID: vascular contributions to cognitive impairment and dementia
WMH: white matter hyperintensities

## Notes

### Author Declarations

The Human Research Ethics Committee of the University of New South Wales approved the COSMIC protocol (HC220222). Contributing cohorts obtained approval from their institutional or national research ethics committees and written informed consent, an applicable waiver or proxy consent, as documented by cohort in Supplement 1, eTable 1. No participants were newly recruited or contacted for this secondary analysis. All individual-level data had been de-identified prior to use in this study.

