## Supplement_1 for "Vascular risk, small vessel disease and cognition: ethnoracial profiles in 14 cohorts"

### Contents

**eMethods 1. Participating Cohorts, Analytic Sample, and Ethnoracial Group Harmonisation**

**eMethods 2. Ethics and Data Governance**

**eMethods 3. Vascular Risk Factors and Cognition**

**eMethods 4. MRI Harmonisation and Cerebral Small Vessel Disease Measures**

**eMethods 5. Statistical Models, Multiplicity, and Missing Data**

**eMethods 6. Secondary and Sensitivity Analyses**

**eMethods 7. Socioeconomic Measures and Sensitivity Analyses**

eTable 1. Cohort Methodology, Data-Collection Timeline, Ethics/Consent, and Ethnoracial Group Classification

eTable 2. Cohort-Level Characteristics

eTable 3. Analytic Sample by Ethnoracial Group

eTable 4. Cohort Publication and Methods-Source Mapping

eTable 5. Risk-Factor Ascertainment by Cohort

eTable 6. Complete Primary Vascular Risk–Brain Association Results

eTable 7. Risk–Cognition Association Results (Supplementary Context)

eTable 8. Whole-Brain WMH Measurement Provenance by Cohort

eTable 9. Data Quality-Control Diagnostics and Their Effect on Reported Estimates

eTable 10. Imaging Processing and Scan Inventory by Cohort

eTable 11. Lacune Prevalence by Cohort Under the Two Central Rating Exercises and the EDIS Cohort Rating

eTable 12. Cognitive Instruments by Cohort and Domain

eTable 13. Primary Multiplicity Framework

eTable 14. Complete Primary Brain–Cognition Association Results

eTable 15. Three-Group Omnibus Tests (White, East Asian, South Asian)

eTable 16. Adjusted Ethnoracial Group Profiles

eTable 17. Model Specifications for Adjusted Ethnoracial Group Profiles

eTable 18. All Pairwise Ethnoracial Group Contrasts (10 Pairs × 23 Outcomes) With Identification Class and the Expanded-Family FDR q

eTable 19. Automated PVS and Visually Rated Lacune Count Contrasts Across Ethnoracial Groups

eTable 20. Outcome-Specific Cohort-by-Ethnoracial-Group Bridge Ledger

eTable 21. Selected Head-Size Sensitivity Analyses for Gross Brain Volumes

eTable 22. Pooled Cohort-Adjusted Versus Bridge-Only Group Contrasts for WMH and Structural Volumes, Without (H1) and With (H2) Intracranial Volume

eTable 23. Within-Cohort Whole-Brain WMH Sensitivity Contrasts

eTable 24. Within-Cohort Group Contrasts Under Four Head-Size Handlings

eTable 25. Continuous Vascular Exposures and Brain Outcomes: Secondary Analysis on the Measured Scale (Per 10 mm Hg and Per 5 kg/m²)

eTable 26. Group-Specific Slopes for the 6 Central Hypertension/Diabetes Associations

eTable 27. Within-Cohort Socioeconomic Sensitivity Analyses

eTable 28. Education-Stratified Whole-Brain WMH Contrasts Within UK Biobank and EDIS

eTable 29. Participant-Level Socioeconomic Measures by Cohort

eTable 30. Sex Modification of the Primary Vascular Risk–Brain and Brain–Cognition Associations

eTable 31. Ethnoracial Group Contrasts for Brain Volumes Under Unprotected Versus Ethnoracial-Group-Protected ComBat-GAM Harmonisation

eTable 32. Socioeconomic Sensitivity of the Associations That Met the False Discovery Rate Threshold

eTable 33. Count Outcomes: Omnibus Tests, Compatibility Bounds and the Smallest Detectable Rate Ratio

eFigure 1. Group-Specific Vascular Risk Slopes

eFigure 2. Joint Tests of Diabetes and Hypertension Associations With Deep Grey Matter

eFigure 3. Bridge-Only Versus Cohort-Adjusted Group Contrasts

eFigure 4. Within-Cohort WMH Contrasts Across Model Specifications

eFigure 5. South Asian Diabetes and Brain Profiles on Aligned Samples

eFigure 6. Robustness of FDR-Surviving Pooled Associations

### Scope of Reporting

Primary result tables use the original outcome-type and cognitive-outcome false discovery rate framework. Alternative scientific-question regrouping is not displayed. This Supplement contains the cohort documentation, the complete primary association grids including nonsignificant results, the group-profile tables, and the secondary and sensitivity analyses cited in the main text; sensitivity results are labelled as such and are not represented as prespecified primary analyses. Cohort attribution distinguishes COSMIC contributions from additional studies. Availability, model samples, and analysis definitions are not interchangeable. Primary and group-profile numerical results incorporate the CU-RISK WMH exclusion. Analyses that were specified or performed but are not reported here are listed in eMethods 6; their omission reflects incomplete results or reporting scope, not statistical significance, and is not evidence of a null association. Additional analyses are archived by the study team.

#### eMethods 1. Participating Cohorts, Analytic Sample, and Ethnoracial Group Harmonisation

The analysis combined data from 14 international cohorts, including studies contributing through the Cohort Studies of Memory in an International Consortium (COSMIC) and additional cohorts. BIOCIS, EDIS, CU-RISK, Renji, and UK Biobank contributed outside COSMIC. Before deduplication there were 12,909 cohort-participant records. Duplicate review identified 75 repeated records (ALBION, 51; SLAS, 15; BIOCIS, 9), and 2 further BIOCIS rows were not participant records, leaving 12,832 unique participants (for Gothenburg H70, KLOSCAD, MAS, PATH, and SLAS, every participant in the cohort’s clinical dataset with recorded age and sex; Methods and the data-completeness paragraph after eTable 5). Eighty CU-RISK participants recorded in the cohort’s masterlist as not included in the study (MRI refusal, ineligibility, or incidental findings such as meningioma or large infarcts; 20 of them with imaging) were then excluded, leaving an analytic sample of 12,752. Ethnoracial group coding was available for 12,478 participants; 274 unclassified/other observations, including 1 SLAS participant without a participant-level group, were excluded from group contrasts but retained in analyses not requiring group comparison. White, East Asian, and South Asian participants formed the primary comparative family; Black (one cohort) and Southeast Asian (two cohorts) participants enter every pairwise contrast with an identification class stated per contrast (eTable 18); participants of Mixed ethnicity (n = 143) are not a contrast group and were excluded from group contrasts. EDIS, SLAS, and UK Biobank contained more than one analytic ethnoracial group. Only UK Biobank provided within-cohort White–Asian bridging; East Asian–South Asian bridging involved UK Biobank, EDIS, and SLAS, varying by outcome (eTable 20). Cohort definitions, recruitment windows, ethics and consent, and the basis for group classification are summarised in eTable 1.

Ethnoracial group ascertainment was not uniform across the contributing studies. UK Biobank collected participant self-reported ethnic background; several Asian cohorts recruited from defined Chinese, Korean, Taiwanese, or South Indian source populations; and the Epidemiology of Dementia in Singapore study drew from Chinese, Malay, and Indian source cohorts. For cohorts whose published protocol did not specify the wording of an ethnoracial-group item, the analytic category reflects the cohort-recorded ethnoracial variable rather than an inferred category based solely on geography. These categories were used as social and contextual analytic groupings, not as biological ancestry measures. Ethnoracial group was not harmonised as a measured variable; cohort-recorded categories were mapped to the broad analytic groups.

Composition of the analysed extracts. Denominators are each cohort’s deduplicated participants (12,752 in total). In 9 cohorts every analysed participant had the same recorded category: White in ALBION (57) and Gothenburg H70 (1196); East Asian in BIOCIS (146), CLAS (3246), CU-RISK (831), KLOSCAD (318), Renji (43) and TIGER (605); and South Asian in MYNAH (721). In these cohorts the recorded category may reflect the recruited source population rather than an individual self-report item (eTable 1). In MAS, 1016 of 1037 participants (98.0%) were recorded as White and 21 (2.0%) as Asian, mixed or not recorded; in PATH, 2441 of 2550 (95.7%) were recorded as White and 109 (4.3%) in other categories. EDIS contributed 300 Chinese (31.3%), 334 Indian (34.9%) and 323 Malay participants (33.8%), and SLAS 196 Chinese (86.0%), 17 Indian (7.5%) and 14 Malay participants (6.1%) and 1 participant without a recorded group (of 228); these were mapped to East Asian, South Asian and Southeast Asian groups. The UK Biobank matched extract contained 181 White, 181 South Asian, 181 Black and 131 Chinese participants and 143 participants of mixed ethnicity (of 817). The 274 participants not assigned to a group (MAS 21, PATH 109, SLAS 1 and UK Biobank 143) were excluded from group contrasts but retained in the pooled association analyses. Each broad group remains heterogeneous: the White group combines Greek, Swedish, Australian and British participants, and the East Asian group combines participants from mainland China, Hong Kong, South Korea, Taiwan, Singapore and the United Kingdom. Because group was largely determined by cohort, group comparisons cannot separate ethnoracial group from cohort-level differences in recruitment, measurement, environment and culture.

The source cohorts were established over different calendar periods. Published windows span the 2001-2002 baseline of the older Personality and Total Health Through Life cohort through recruitment beginning in 2022 for the Biomarkers and Cognition Study, Singapore. Longitudinal cohorts had repeated visits, and imaging was acquired at cohort-specific waves; eTable 1 reports the published recruitment and assessment windows relevant to interpreting the timing of source data.

Clinical–imaging linkage. Gothenburg H70 and SLAS clinical records were linked using participant identifiers shared across the cohort’s datasets and checked against age and sex. KLOSCAD imaging records were linked to clinical records through the first-MRI scan identifier, with repeat scans set aside; the study team confirmed the socioeconomic participant linkage described in eMethods 7. BMI, APOE, and vascular history were taken from the linked participant's clinical record. Renji sex codes lacked interpretable labels: Renji was excluded from sex-marginalised group profiles but retained in eligible within-cohort models. These linkage and coding details affect cohort eligibility and should not be inferred from a cohort's overall availability count.

The COSMIC collaboration and cognitive harmonisation methods provide relevant methodological context. ^1–3^

#### eMethods 2. Ethics and Data Governance

This secondary analysis used data from COSMIC-contributing studies and additional cohorts; no participants were newly recruited or contacted. The COSMIC protocol was approved by the University of New South Wales Human Research Ethics Committee (HC220222; May 27, 2022-May 26, 2027). Its governance provisions apply to data contributed through COSMIC and require evidence of appropriate local ethics approval and primary-study consent or an applicable waiver before release. Those provisions do not establish COSMIC membership or replace the ethics, consent, and data-access requirements of the additional cohorts. Published cohort-level approvals and consent procedures available from each cohort are summarised in eTable 1.

#### eMethods 3. Vascular Risk Factors and Cognition

The exposure panel includes hypertension, diabetes, BMI, hypercholesterolaemia, smoking, alcohol consumption, vascular history, APOE ε4, and education. Variables retain cohort-specific ascertainment and harmonised analysis coding; neither central processing nor a shared variable name establishes measurement equivalence. UK Biobank indicators were reconstructed from available diagnosis, treatment, blood-pressure, and laboratory fields. Cohort definitions and ascertainment modes are provided in eTable 5, and the smoking and alcohol coding rules are described below. BMI is continuous in every model; no categorical BMI scheme was used.

Smoking and alcohol coding. Smoking was harmonised to never, former, and current categories; models compared current with never smokers and excluded former smokers. In each contributing cohort, never smokers were identified from items that distinguished never from former smoking: a never-smoked category (Gothenburg H70, MYNAH, EDIS and UK Biobank), no smoking history (CLAS), never having smoked tobacco regularly (MAS), neither current nor past smoking (PATH), a non-smoker category recorded alongside a separate past- or ex-smoker category (ALBION, CU-RISK and SLAS), or the lowest level of a three-level smoking-status variable (TIGER). KLOSCAD recorded only the amount smoked per day and was not used, and BIOCIS and Renji did not record smoking status. Alcohol consumption was harmonised to the COSMIC three-level classification (never, moderate, heavy) from each cohort’s frequency and quantity items, and models compared heavy with moderate consumption. Heavy consumption denotes the cohort’s highest consumption category: for the AUDIT-type items in MAS and PATH, drinking 2 to 3 times a week or more with 5 or more drinks on a drinking day (in PATH, the same threshold was applied to men and women); for KLOSCAD, daily drinking, or drinking on 2 or more days a week with 4 or more drinks per drinking day; for UK Biobank, which recorded frequency only (field 1558 at the imaging visit), daily or almost daily drinking, with never drinkers as the lowest category; for the remaining cohorts, the top category of the cohort’s own frequency or quantity item (or current drinking where only drinking status was recorded). Category boundaries therefore differ by cohort, and the heavy-versus-moderate contrast should be read as a within-cohort ordinal contrast rather than an equivalent intake threshold; the cohort-specific rules are documented in the harmonisation code, which is available from the corresponding author on request.

Education is expressed as years or a years-equivalent derived from cohort-specific qualification categories. Association analyses use a screening-based global cognitive score and the memory, processing-speed, executive-function, and language scores; the instrument used for each domain in each cohort is listed in eTable 12. The main 39 brain–cognition comparisons concern screening-based global cognition, memory, and processing speed; the complete implemented grid has 65 comparisons. Group-profile analyses use a separate global composite derived from processing speed, memory, and executive function. The two global measures must not be interchanged. The screening-based score was unavailable in UK Biobank, which contributed memory, processing-speed, and executive-function scores. Harmonisation used within-cohort rank-normal transformation, winsorisation, and age-, sex-, and education-referencing; covariates were also included in the association models.

Depression remains in the implemented computational correction families (20 risk–MRI and 3 risk–cognition tests) but is not substantively interpreted, because cohort definitions combine differing screening thresholds and clinical diagnoses. Those rows remained in the complete original families when affected q values were recalculated after the WMH exclusion. See eTables 6, 7, and 13.

UK Biobank exposure definitions. Hypertension was defined by systolic pressure of at least 140 mm Hg or diastolic pressure of at least 90 mm Hg, antihypertensive medication, or a reported physician diagnosis (fields 6150 and 20002). Pressure used the mean of 2 seated readings (fields 4080 and 4079) at imaging, with baseline readings used when imaging-visit values were missing. Where the imaging-visit answer was missing or declined, education (10 participants) and smoking (7) used the baseline answer, and blood pressure used the available imaging-visit reading (1).

Diabetes was defined by reported physician diagnosis (fields 2443 and 20002), the available medication indicator, or glycated hemoglobin of at least 48 mmol/mol (field 30750). Medication indicators were derived from UK Biobank touchscreen items 6177 and 6153. Treatment codes (field 20003) were not available; oral glucose-lowering treatment alone was not comprehensively captured by the medication component, so reported diagnosis remained important for ascertainment.

Hypercholesterolaemia was defined by non–high-density-lipoprotein cholesterol of at least 4.1 mmol/L or lipid-lowering medication. Non–high-density-lipoprotein cholesterol was total cholesterol (field 30690) minus high-density-lipoprotein cholesterol (field 30760). BMI used field 21001; the descriptive obesity indicator used at least 30 kg/m². An indicator was positive if any observed component was positive, negative if all observed components were negative, and missing if no component was observed; missing components were not coded as negative.

For group profiles, the separate global composite averaged harmonised processing-speed, memory, and executive-function scores only when all 3 were available and was then restandardised within cohort. The screening-based global score used for the two-stage association analyses had different instrument and cohort coverage. Qualification-derived education values and the SLAS-I mapping require the sensitivity interpretation described with the complete association results.

#### eMethods 4. MRI Harmonisation and Cerebral Small Vessel Disease Measures

MRI processing was cohort- and measure-specific (eTables 8–10). Structural measures used ComBat-GAM–harmonised values where available and native values otherwise, followed by within-cohort standardisation. The harmonisation fit protected nonlinear age and sex and required at least 10 observations per scanner batch; 4416 participants in 20 batches were harmonised. EDIS gross-volume measures and the BIOCIS CAT12 stream remained outside that harmonisation fit. Four cohorts (Gothenburg H70, KLOSCAD, PATH, and SLAS; 1685 reconstructions) used the documented FreeSurfer 7.1.0 installation. For the other cohorts, the FreeSurfer version is reported as recorded by the cohort and is not inferred where unrecorded. PATH Wave 2 reconstructions additionally underwent visual quality review (fsqc). Cortical thickness was not adjusted for intracranial volume. WMH location-scale harmonisation was fitted to log10(volume + 1) in eligible Gothenburg H70, KLOSCAD, MAS, PATH, CU-RISK, and SLAS data. In the risk–MRI analysis, these harmonised values were used for those cohorts; native WMH outside that stratum used ln(volume + 0.001), followed by within-cohort standardisation. Group-profile and brain–cognition analyses instead used the harmonised log10 values with log10(native volume + 1) fallback. Standardisation preceded model-specific complete-case restriction. Thus the analysis streams do not use an identical WMH transformation. WMH measurements from 13 CU-RISK participants that failed visual quality control because of segmentation failure were set to missing before analysis-specific transformation and within-cohort standardisation. Participants remained eligible for non-WMH analyses. The harmonisation fit was unchanged because it already excluded these measurements. The other 25 records without UBO Detector output had no WMH values. Primary group-profile, risk–MRI, and brain–cognition results apply this exclusion; analyses that are not reported are listed in eMethods 6.

Basal-ganglia and centrum-semiovale perivascular space (PVS) counts were produced with Long-PVSUNet in all 8 contributing cohorts. The method uses a five-fold LongUNet ensemble using T1-weighted and T2-FLAIR images, connected-component counts, and the median count across folds. Images were registered to 1-mm MNI space with a softmax threshold above 0.5. Software versions and per-cohort run configurations were not recorded for every run. The counts entering the models had been harmonised across cohorts (zero-inflated Sichel generalised additive model with cohort random intercepts removed by a discrete probability-integral transform), which attenuated between-cohort differences in mean count and dispersion before analysis. One segmentation pipeline was applied in every cohort; the upstream harmonisation removes cohort-level shifts in count but not acquisition-related differences in what that pipeline detects as a perivascular space. Following STRIVE-2 terminology, the manuscript uses PVS rather than enlarged PVS; the counted structures are unchanged.

Lacunes were rated centrally by one primary rater in 2 exercises that differ in protocol and reliability testing. In 7 cohorts (CU-RISK, Gothenburg H70, KLOSCAD, MAS, PATH, Renji and SLAS; 3164 scans), rating followed a STRIVE-based protocol (3–15 mm, cerebrospinal-fluid-isointense, non-cortical cavities, with a 1–3 likelihood rating). A second rater, blinded, re-rated a stratified subsample of 120 scans drawn proportionally from the 7 cohorts and enriched for lacune-positive cases (60 positive, 60 negative): percent agreement was 65.8% (79 of 120) and Cohen’s kappa 0.317 (95% bootstrap CI, 0.151–0.478). For the double-rated scans, presence was based on a lesion identified by either rater.

When both raters recorded lacunes, the combined-count rule sums the raters’ counts without lesion-level deduplication, whereas concordant double-rated scans retain the primary rater’s count; which rule applied to each double-rated scan could not be verified. Other rules use the positive rater’s count when only one is positive, retain the primary count for singly rated scans, convert >N entries to N + 1, and treat blank rating entries as rated-negative. Every identified lacune was subsequently verified by a radiologist. This verifies lesion presence but does not establish that summed counts are unique-lesion counts.

In UK Biobank (817 scans), the same primary rater rated lacunes de novo under STRIVE-2 criteria (hippocampal region excluded; a lesion counted as present at a likelihood rating of 2 or above) for a companion analysis of the same matched UK Biobank extract by the study team (Husein et al., manuscript in submission), which describes the matching, the rating procedures and the statistical approach of that analysis. A second rater rated 78 scans (Cohen’s kappa 0.721; raw agreement 94.9%, 74 of 78), and flagged lesions were validated by a radiologist; those ratings are the UK Biobank lacune counts analysed here. Intra-rater reliability was not measured in either exercise. Because the 2 exercises differ in reliability, differences in measurement error between them are not removed by the analytic design. In EDIS (866 participants with a rating; 152 with at least 1 lacune), lacunes had been graded by the cohort’s own trained raters under STRIVE criteria (round or ovoid lesions 3–15 mm with cerebrospinal-fluid-like signal) within a three-country study in which a central rater re-graded 30 scans from each centre (intraclass correlation for lacunes, 0.90; Hilal et al. 2017 J Neurol Neurosurg Psychiatry). These counts were delivered with the EDIS dataset, were not part of either central exercise, and EDIS has no PVS ratings.

Per-cohort processing details for both markers are tabulated in eTable 10. For vascular risk–MRI analyses, PVS and lacune counts were modelled with negative-binomial regression and lesion presence with logistic regression. In primary brain–cognition models, counts entered as linear predictors per count, not as negative-binomial outcomes or standardised predictors. These markers are reported separately because they differ in measurement and pathological interpretation; no single summary score was substituted for the marker-specific analyses.

Harmonisation and MRI standards are described in the cited methodological publications. ^4–6^

Long-PVSUNet uses T1-weighted and T2-FLAIR inputs; the software version and model checkpoint used for each run were not recorded. ^7^

#### eMethods 5. Statistical Models, Multiplicity, and Missing Data

Within-cohort regression models adjusted for age, sex, and education; education was omitted when it was the exposure. WMH and volume terms also required eTIV, whereas cortical thickness and count measures did not. Complete-case eligibility was evaluated before and after exposure recoding and required at least 30 participants. Binary exposures required both levels and at least 5 exposed participants; logistic outcomes required at least 5 events and 5 nonevents. Current smoking was compared with never smoking, excluding former smokers; heavy alcohol consumption was compared with moderate consumption. Negative-binomial models used a log link, with no offset, hurdle, or zero-inflation term. Pooled estimates used restricted-maximum-likelihood random-effects meta-analysis with Wald 95% CIs. Risk–MRI pooling was performed within pipeline strata and retained estimable models with at least 2 cohorts; the displayed four-cohort alcohol–lacune-count result remains in its original correction family. Single-cohort pipeline estimates are descriptive and excluded from that correction. Brain–cognition and risk–cognition pooling required at least 4 cohorts. Brain–cognition analyses combined the available WMH pipelines rather than stratifying them. Generalised-model fits that produced a model-fitting warning were omitted from pooling. Eight lacune-count rows could not be fitted: 7 from KLOSCAD and the alcohol model from CU-RISK. KLOSCAD smoking was separately ineligible because no participants remained after exposure preparation. The warning handler discarded the original warning messages, so these labels do not establish nonconvergence. Both cohorts contributed to corresponding eligible lacune-presence models; no omitted count estimate was replaced by a presence estimate. Knapp–Hartung and leave-one-cohort-out results are sensitivity analyses; prediction intervals use a t distribution with k − 2 degrees of freedom.

Primary *q* values follow the original outcome-type framework: risk–MRI has 24 binary-CSVD, 32 count-CSVD, 16 cortical, 64 subcortical, and 24 WMH tests. Brain–cognition has 5 separate families of 13 predictors, and risk–cognition, reported in this Supplement as context, has 1 family of 21 tests. The full grids, including depression rows retained for computational transparency, are shown in eTables 6, 7 and 14. Depression is not clinically interpreted. The alternative scientific-question FDR regrouping is excluded from this presentation. The primary framework and test counts are summarised in eTable 13.

Primary continuous and binary group profiles were fitted as additive linear models with ethnoracial group, cohort, age, and sex; the binary models were linear-probability models. Estimated marginal levels used equal cohort weights and omitted education and eTIV. The primary three-group pairwise family contained 67 estimable contrasts, distinct from the expanded pairwise family in eTable 18. Negative-binomial PVS and lacune group-profile models included group, age, sex, and education but no cohort term, so they remain descriptive; cohort-adjusted fits were examined as sensitivity analyses (eTable 19 footnote), and cohort-adjusted levels with the terms of the other profiles are given in eTable 16C, with their three-group omnibus tests corrected as a separate FDR family of 7 outcomes (eTable 15). These quantities are not random-effects pooled group means or population reference values.

Secondary continuous-exposure analyses report systolic and diastolic pressure per 10 mm Hg and BMI per 5 kg/m² across 60 tests in their designated outcome-type families (eTable 25). Sensitivity and post hoc modules retain their own labelled correction scopes. Their results do not replace the primary *q* values. A q value rounded to 0.050 can fall on either side of 0.05. Decisions use unrounded values; additional digits are shown for near-threshold results, including diabetes–deep WMH (q = 0.05027; not FDR-significant).

Analyses used R 4.3.2 with metafor 4.8.0, emmeans 2.0.1, MASS 7.3.60, ComBatFamily 0.2.2, mgcv 1.9.0, lme4 1.1.37, dplyr 1.1.4, data.table 1.17.0, and broom 1.0.12. Sex modification of the primary associations was examined as a sensitivity analysis (eTable 30); moderated indirect-association estimates are not reported (eMethods 6).

Random-effects meta-analysis and Benjamini–Hochberg correction follow the cited methods. ^8,9^

#### eMethods 6. Secondary and Sensitivity Analyses

Group-specific slopes and interaction tests used one-stage models with risk factor × ethnoracial group, cohort, age, and sex, without education or eTIV. Gaussian models were used for continuous outcomes and negative-binomial models for counts. Group-specific slopes were estimated from these interaction models, not by two-stage meta-analysis within each ethnoracial group. The global cognitive outcome in this module was the three-domain composite. Omnibus interaction tests included all estimable groups and were reported as nominal P values; the six central hypertension and diabetes associations are shown in eTable 26 and eFigure 1. These secondary analyses did not redefine the primary multiplicity families.

Within-cohort head-size comparisons used age, sex, and education in H1 and added eTIV in H2, on identical participants (eTables 23 and 24; eFigures 4 and 5); pooled gross-volume profiles were refitted with eTIV in eTable 21. Bridge-only comparisons reestimated each headline group contrast within the cohorts observing both compared groups, pooled with Knapp–Hartung adjustment where more than one cohort contributed, and compared them with the cohort-adjusted pooled estimate without (H1) and with (H2) intracranial volume (eTable 22; eFigure 3). Robustness displays for the FDR-surviving pooled associations show Wald and Knapp–Hartung 95% CIs, prediction intervals, and leave-one-cohort-out ranges (eFigure 6); multivariate random-effects models with joint tests were used for the deep grey-matter nuclei (eFigure 2). Compatibility limits and smallest detectable rate ratios for the count-marker results are given in eTable 33.

Analyses specified or performed but not reported. Six indirect pathways from hypertension or diabetes through WMH or hippocampal volume to processing speed or memory were specified, with product-of-coefficients, joint-path, Sobel, Monte Carlo, and cohort-bootstrap procedures. Complete results for the pooled indirect pathways were not available, and the one-stage alternative changed the random-effects structure for one WMH pathway without complete diagnostics; no indirect-association estimate is therefore reported, and no causal mediation is inferred from cross-sectional data. Moderated indirect-association estimates and one-stage overlays for the robustness display are likewise not reported because their results were incomplete. A post hoc extension (single-marker versus joint CSVD–cognition models, mutually adjusted vascular-exposure models, and within-model exposure-coefficient contrasts on identical participants) also lacked complete results and is not reported. The socioeconomic-covariate sensitivity of the FDR-surviving pooled associations is reported in eTable 32 (eMethods 7). Sex modification of the primary associations and ethnoracial-group-protected ComBat-GAM harmonisation are reported in eTables 30 and 31. Additional sensitivity analyses that were performed (education-free models; within-cohort versus pooled-SD standardisation; re-pooling without cohorts outside high-income economies; age-stratified, alternative-specification, and cohort-adjusted count contrasts) and exploratory clinical-context analyses (diabetes probability across BMI, blood-pressure splines, hypertension-control categories, area deprivation, and sequential socioeconomic adjustment) are retained in the study archive and are available from the corresponding author. None is used to support the conclusions. These restrictions reflect incomplete results or reporting scope, not statistical significance.

#### eMethods 7. Socioeconomic Measures and Sensitivity Analyses

Participant-level socioeconomic measures beyond education were available in eight cohorts: household income or financial position in UK Biobank, Gothenburg H70, TIGER, MYNAH, RISK and KLOSCAD; occupation or occupational position in Gothenburg H70, TIGER, CLAS, MAS, MYNAH and KLOSCAD; and economic disadvantage (medical aid) and medical-benefit type in KLOSCAD (eTable 29). No study-wide socioeconomic variable exists; measures retain their source categories and are not pooled on a shared monetary or occupational scale. Education is not replaced: the harmonised years of education remain the education covariate in every model. Measures from the baseline wave are used, and no window is imposed between the socioeconomic assessment and the MRI.

Two sets of socioeconomic sensitivity analyses are reported. Within cohorts, household income band (UK Biobank) or years of education (EDIS) was added to the age- and sex-adjusted within-cohort group models on identical participants (eTable 27), and whole-brain WMH contrasts were refitted within education strata (eTable 28). KLOSCAD socioeconomic participant linkage was confirmed by the study team. In the socioeconomic-covariate sensitivity of the FDR-surviving pooled associations (eTable 32), each cohort's measure entered its cohort-specific model in source categories, one measure at a time, the model without it was refitted on the same participants, and the cohort estimates were re-pooled; household income or occupation was available in eight cohorts. As a robustness check on the KLOSCAD linkage, estimates are shown across five alternative linkage specifications.

Interpretation of ethnoracial and covariate-adjusted associations follows the distinction between social categories and causal effects. ^10,11^

#### eTable 1. Cohort Methodology, Data-Collection Timeline, Ethics/Consent, and Ethnoracial Group Classification

| **Cohort** | **Setting / source population** | **Published recruitment / assessment window** | **Age / design** | **Ethics and consent** | **Ethnoracial-group basis in this analysis** | **Method source** |
| --- | --- | --- | --- | --- | --- | --- |
| Aiginition Longitudinal Biomarker Investigation Of Neurodegeneration (ALBION) | Athens, Greece; community-dwelling participants recruited through the Cognitive Disorders Clinic, Aiginition University Hospital | Initiated 2018; ongoing longitudinal follow-up | Adults aged ≥40 years (recruitment minimum confirmed by the ALBION study team; earlier published descriptions report ≥50 years) who were cognitively normal or had mild cognitive impairment; dementia was excluded. | Written informed consent was obtained. The cohort was conducted at the Cognitive Disorders Clinic of Aiginition University Hospital. | This analysis included White participants. Published cohort reports do not describe a standardised ethnoracial group question; classification therefore follows the cohort-recorded ethnoracial variable. | Kalligerou et al. Postgrad Med. 2019;131:501-508. doi:10.1080/00325481.2019.1663708.^12^ |
| Biomarkers and Cognition Study, Singapore (BIOCIS) | Singapore; community-based recruitment through the Dementia Research Center, Nanyang Technological University | Recruitment began February 2022; annual assessment in a 5-year longitudinal study | Age 30-95 years; cognitively unimpaired and cognitively impaired participants | Nanyang Technological University Institutional Review Board (NTU-IRB-2021-1036); informed consent; Declaration of Helsinki/local regulations. | Published cohort includes Chinese, Indian, and Malay participants; the present study extract contributed East Asian participants. | Leow et al. J Prev Alzheimers Dis. 2024;11:1093-1105. doi:10.14283/jpad.2024.89.^13^ |
| China Longitudinal Aging Study (CLAS) | China; national multicentre community cohort across 15 centres in 8 provinces/municipalities | Study initiated 2011; baseline with planned 1- and 3-year follow-up; ongoing extensions | Representative community samples aged ≥60 years | Institutional ethics approval and signed informed consent are reported in cohort publications. | China-based community cohort; present study extract contributed East Asian participants. Published methodology does not describe one uniform ethnoracial group questionnaire across centres. | Xiao et al. Shanghai Arch Psychiatry. 2013;25:91-98. doi:10.3969/j.issn.1002-0829.2013.02.005; Xiao et al. J Ment Health. 2016;25:131-136.^14,15^ |
| Epidemiology of Dementia in Singapore (EDIS) | Singapore; participants drawn from the Singapore Epidemiology of Eye Diseases source cohorts | Assessment was staggered across source cohorts: Singapore Chinese Eye Study 2009-2011; Singapore Malay Eye Study 2010-2013; Singapore Indian Eye Study 2013-2015. | Community-dwelling adults; cognitive screening and detailed assessment focused on age ≥60 years | Singapore Eye Research Institute and National Healthcare Group Domain Specific Review Board; written informed consent in preferred language by bilingual coordinators; Declaration of Helsinki. | Source cohort identity (Chinese, Malay, Indian) supported mapping to East Asian, Southeast Asian, and South Asian groups. | Hilal et al. J Neurol Neurosurg Psychiatry. 2013;84:686-692. doi:10.1136/jnnp-2012-304080; later multiethnic EDIS reports.^16^ |
| Gothenburg H70 Birth Cohort Study (Gothenburg H70) | Gothenburg, Sweden; population-register birth cohort | 1944 birth-cohort baseline examination 2014-2016 | Residents born in 1944 on prespecified dates; baseline mean age approximately 70.5 years | Regional Ethical Review Board in Gothenburg (including approval 869-13 and related amendments); written informed consent; relative consent when participants could not consent. | Present study extract contributed White participants. Published H70 methods do not specify a standardised ethnoracial group questionnaire for this analysis. | Rydberg Sterner et al. Eur J Epidemiol. 2019;34:191-209. doi:10.1007/s10654-018-0459-8.^17^ |
| Korean Longitudinal Study on Cognitive Aging and Dementia (KLOSCAD) | South Korea; nationwide 13-district, multicentre community sample | Baseline November 2010-October 2012; follow-up every 2 years | Random sample of community-dwelling Korean adults aged ≥60 years | Seoul National University Bundang Hospital Institutional Review Board; written informed consent from participants or legal guardians. | Korean community cohort; present study extract contributed East Asian participants. | Han et al. Psychiatry Investig. 2018;15:767-774. doi:10.30773/pi.2018.06.02.^18^ |
| Sydney Memory and Ageing Study (MAS) | Sydney, Australia; community sample recruited from electoral rolls | Wave 1 recruitment and assessment September 2005-November 2007; biennial follow-up | Community-dwelling adults aged 70-90 years without dementia at baseline | University of New South Wales and South Eastern Sydney/Illawarra Area Health Service ethics committees; written informed consent. | 1016 of 1037 analysed MAS participants (98.0%) were recorded as White and entered White contrasts; the 21 recorded as Asian, mixed or not recorded were excluded from group contrasts but retained in pooled association analyses (eMethods 1). | Sachdev et al. Int Psychogeriatr. 2010;22:1248-1264. doi:10.1017/S1041610210001067.^19^ |
| Mysore studies of Natal effects on Ageing and Health (MYNAH) | Mysore, India; traced Mysore Birth Records Cohort | Birth records from 1934 onward; late-life follow-up protocol published 2017 | Approximately 800 traced men and women aged >55 years with an informant | CSI Holdsworth Memorial Hospital research ethics committee; full informed consent, witnessed verbal consent for illiterate participants, and relative assent procedures when capacity was impaired. | South Indian source cohort; present study extract contributed South Asian participants. | Krishna et al. BMJ Open. 2017;7:e012552. doi:10.1136/bmjopen-2016-012552.^20^ |
| Personality and Total Health Through Life (PATH) study | Canberra and Queanbeyan, Australia; random electoral-roll sample | Older cohort: wave 1 2001-2002; wave 2 2005-2006; wave 3 2009-2010; wave 4 2013-2015. | Older cohort recruited at age 60-64 years and reassessed approximately every 4 years | Source cohort: Australian National University Human Research Ethics Committee. MRI substudy: Australian National University and UNSW Sydney ethics committees (as advised by the PATH investigators). Written informed consent. | 2441 of 2550 analysed PATH participants (95.7%) were recorded as White and entered White contrasts; the 109 recorded in other categories were excluded from group contrasts but retained in pooled association analyses (eMethods 1). | Anstey et al. Int J Epidemiol. 2012;41:951-960. doi:10.1093/ije/dyr025; prior COSMIC imaging analyses.^21^ |
| Chinese University of Hong Kong-Risk Index for Subclinical Brain Lesions (RISK / CU-RISK) | Hong Kong SAR, China; community-based older-adult cohort | Baseline and 3-year follow-up reported; ethics approval CRE-2011.090 | Published CU-RISK protocol: Chinese adults aged 65-85 years, functionally independent, without stroke/TIA or dementia | Joint Chinese University of Hong Kong-New Territories East Cluster Ethics Committee (CRE-2011.090); written informed consent. | Published eligibility explicitly specified Chinese ethnicity; present study extract contributed East Asian participants. | Lam et al. Alzheimers Dement (Amst). 2019;11:721-729. doi:10.1016/j.dadm.2019.09.003.^22^ |
| Renji Cerebral Small Vessel Disease Cohort Study (Renji) | Shanghai, China; community-dwelling controls recruited through the Renji Hospital stroke clinic | July 2015-February 2018 | Source study: consecutive post-lacunar-stroke cerebral small vessel disease patients and controls, age 50-85 years, dementia excluded; the present extract is the study's 43 dementia-free controls | Research Ethics Committee of Renji Hospital, Shanghai Jiao Tong University; signed informed consent required. | Chinese clinical cohort; present study extract contributed East Asian participants. | Du et al. Neuroimage Clin. 2019;22:101712. doi:10.1016/j.nicl.2019.101712.^23^ |
| Singapore Longitudinal Ageing Studies (SLAS) | Singapore; community-dwelling older adults | SLAS-1 2003-2005; SLAS-2 2009-2013; follow-up assessments approximately 3-5 years apart. | Population-based adults aged ≥55 years | National University of Singapore Institutional Review Board; written informed consent. | This analysis included East Asian and South Asian participants; classification follows the cohort-recorded ethnoracial variable and supports East Asian–South Asian within-cohort bridging. | Published Singapore Longitudinal Ageing Studies methodology and follow-up reports; prior COSMIC imaging analyses.^24^ |
| Taiwan Initiative for Geriatric Epidemiological Research (TIGER) | Taipei, Taiwan; National Taiwan University Hospital senior health-check program / community-dwelling older adults | Phase I baseline 2011-2013; follow-up 2013-2015, 2015-2017, 2017-2019, 2019-2022; phase II added in 2019 | Community-dwelling adults aged ≥65 years; prospective cognition cohort | National Taiwan University Hospital Research Ethics Committee; written informed consent before enrolment. | Taiwanese community cohort; present study extract contributed East Asian participants. | Hsieh et al. Epidemiol Health. Cohort profile e2024057.^25^ |
| UK Biobank | England, Scotland, and Wales; National Health Service invitees | Baseline recruitment 2006-2010; multimodal imaging began 2014 | Approximately 500,000 adults aged 40-69 years at baseline; imaging subset re-invited from existing cohort | National Information Governance Board for Health and Social Care and NHS North West Center for Research Ethics Committee (11/NW/0382); consent includes longitudinal record linkage. | Ethnic background was participant self-report; the present analytic extract contributed White, East Asian, South Asian, and Black participants. | Littlejohns et al. Nat Commun. 2020;11:2624. doi:10.1038/s41467-020-15948-9.^26,27^ |

Published cohort windows document source-study timing; repeated-wave cohorts may contribute a later visit or imaging wave. Ethnoracial group classification reflects the variable recorded by each cohort and the ascertainment information available from each cohort protocol.

#### eTable 2. Cohort-Level Characteristics

| **Cohort** | **N raw matched** | **Age mean (SD)** | **Age range** | **Female** | **Male** | **Sex missing or uninterpretable** | **Note** |
| --- | --- | --- | --- | --- | --- | --- | --- |
| ALBION | 108 | 63.1 (10.7)* | Not reported* | 69 | 39 | 0 | Published eligibility begins at age ≥50 years, and the ALBION study team has confirmed recruitment from age 40; the cohort dataset contains one age value that could not be verified (removed with the duplicate records). |
| BIOCIS | 157 | 61.6 (12.6) | 30.9-89.9 | 85 | 61 | 11 |  |
| CLAS | 3246 | 71.5 (8.0) | 53.0-99.0 | 1765 | 1458 | 23 |  |
| EDIS | 957 | 70.2 (6.6) | 60.0-88.0 | 495 | 462 | 0 |  |
| Gothenburg H70 | 1196 | 70.8 (0.3) | 70.2-72.5 | 640 | 556 | 0 |  |
| KLOSCAD | 318 | 71.7 (6.7) | 59.0-89.0 | 185 | 133 | 0 |  |
| MAS | 1037 | 78.8 (4.8) | 70.5-90.5 | 572 | 465 | 0 |  |
| MYNAH | 721 | 62.4 (5.3) | 55.0-80.5 | 313 | 408 | 0 |  |
| PATH | 2550 | 66.6 (1.5) | 64.0-70.0 | 1234 | 1316 | 0 |  |
| RISK | 911 | 71.9 (5.1) | 63.3-89.8† | 561 | 349 | 1 | Analytic range is wider than the published CU-RISK eligibility range (65-85 years); the range reported is that observed in the analysed data. |
| Renji | 43 | 65.7 (4.8) | 56.0-75.0 | Not interpretable | Not interpretable | 43 | Unlabelled codes; retained in eligible within-cohort models, excluded from sex-marginalised profiles. |
| SLAS | 243 | 73.4 (7.6) | 56.0-94.0 | 163 | 80 | 0 |  |
| TIGER | 605 | 73.2 (5.5) | 64.5-88.2 | 326 | 279 | 0 |  |
| UK Biobank | 817 | 62.7 (6.7) | 46.0-81.0 | 465 | 352 | 0 |  |
| TOTAL | 12,909 | 69.8 (7.2) | 30.9-99.0* | 6873 | 5958 | 78 |  |

Counts are shown before duplicate removal; the final deduplicated sample contained 12,832 unique participants; 80 CU-RISK participants recorded by the cohort as not included in the study were then excluded (analytic sample, 12,752). The sex totals include only interpretable labels: all 43 Renji records are included in the missing-or-uninterpretable column.

*The ALBION dataset contains one age value that is incompatible with published adult eligibility criteria; the ALBION age range is therefore not reported, because the value cannot be verified, and the overall displayed age range omits that value. †The analysed CU-RISK data span 63-90 years, wider than the published CU-RISK eligibility range of 65-85 years; the range reported is that observed in the analysed data.

#### eTable 3. Analytic Sample by Ethnoracial Group

| **Group** | **N** | **Cohorts** | **Age mean (SD)** | **Female** | **Male** | **Sex missing** | **Role** |
| --- | --- | --- | --- | --- | --- | --- | --- |
| Black | 181 | 1 | 62.8 (5.0) | 96 | 85 | 0 | Contrast group (identification per pair) |
| East Asian | 5816 | 9 | 71.2 (7.7) | 3233 | 2517 | 66 | Primary |
| South Asian | 1253 | 4 | 64.6 (6.4) | 577 | 676 | 0 | Primary |
| Southeast Asian | 337 | 2 | 71.2 (7.1) | 189 | 148 | 0 | Contrast group (identification per pair) |
| White | 4891 | 5 | 70.1 (5.7) | 2520 | 2371 | 0 | Primary |
| Unclassified/other | 274 | 4 | 64.0 (7.7) | 159 | 115 | 0 | Excluded from group contrasts |
| Total | 12752 | 14 | 69.8 (7.2) | 6774 | 5912 | 66 | Overall |

#### eTable 4. Cohort Publication and Methods-Source Mapping

| **Cohort** | **Publication title** | **Publication scope** | **Identifiers** |
| --- | --- | --- | --- |
| ALBION | Aiginition Longitudinal Biomarker Investigation Of Neurodegeneration (ALBION): study design, cohort description, and preliminary data^12^ | Study-design paper | DOI: 10.1080/00325481.2019.1663708PMID: 31483196 |
| BIOCIS | Biomarkers and Cognition Study, Singapore (BIOCIS): Protocol, Study Design, and Preliminary Findings^13^ | Protocol and preliminary cohort report | DOI: 10.14283/jpad.2024.89PMID: 39044522 |
| CLAS | Methodology of China's national study on the evaluation, early recognition, and treatment of psychological problems in the elderly: the China Longitudinal Aging Study (CLAS)^14^ | National methodology and Shanghai baseline cohort papers | DOI: 10.3969/j.issn.1002-0829.2013.02.005PMID: 24991140 |
| CLAS | The China longitudinal ageing study: overview of the demographic, psychosocial and cognitive data of the Shanghai sample^15^ | National methodology and Shanghai baseline cohort papers | DOI: 10.3109/09638237.2015.1124385PMID: 26758526 |
| EDIS | Prevalence of cognitive impairment in Chinese: epidemiology of dementia in Singapore study^16^ | Primary cohort-methods paper for the Chinese EDIS component; does not alone describe all ethnic components | DOI: 10.1136/jnnp-2012-304080PMID: 23385846 |
| Gothenburg H70 | The Gothenburg H70 Birth cohort study 2014-16: design, methods and study population^17^ | Birth-cohort design and methods paper | DOI: 10.1007/s10654-018-0459-8PMID: 30421322 |
| KLOSCAD | Overview of the Korean Longitudinal Study on Cognitive Aging and Dementia^18^ | Nationwide cohort overview | DOI: 10.30773/pi.2018.06.02PMID: 30086611 |
| MAS | The Sydney Memory and Ageing Study (MAS): methodology and baseline medical and neuropsychiatric characteristics of an elderly epidemiological non-demented cohort of Australians aged 70-90 years^19^ | Original cohort methodology and baseline paper | DOI: 10.1017/S1041610210001067PMID: 20637138 |
| MYNAH | Birth size, risk factors across life and cognition in late life: protocol of prospective longitudinal follow-up of the MYNAH (MYsore studies of Natal effects on Ageing and Health) cohort^20^ | Prospective follow-up protocol | DOI: 10.1136/bmjopen-2016-012552PMID: 28209604 |
| PATH | Cohort profile: the PATH through life project^21^ | Cohort profile | DOI: 10.1093/ije/dyr025PMID: 21349904 |
| CU-RISK | Peak width of skeletonized mean diffusivity and its association with age-related cognitive alterations and vascular risk factors^22^ | Primary analysis paper whose Methods describe CU-RISK recruitment and imaging; not a standalone protocol | DOI: 10.1016/j.dadm.2019.09.003PMID: 31700990 |
| Renji | Structural brain network measures are superior to vascular burden scores in predicting early cognitive impairment in post stroke patients with small vessel disease^23^ | Source-study Methods including controls; the present analysis uses the 43 controls, not the stroke cases | DOI: 10.1016/j.nicl.2019.101712PMID: 30772684 |
| SLAS | Development, Validation and Field Evaluation of the Singapore Longitudinal Ageing Study (SLAS) Risk Index for Prediction of Mild Cognitive Impairment and Dementia^24^ | Primary methods description of SLAS-1 and SLAS-2 within a risk-index study; not a standalone cohort-profile paper | DOI: 10.14283/jpad.2021.19PMID: 34101792 |
| TIGER | Cohort profile: the Taiwan Initiative for Geriatric Epidemiological Research - a prospective cohort study on cognition^25^ | Cohort profile | DOI: 10.4178/epih.e2024057PMID: 38938011 |
| UK Biobank | UK biobank: an open access resource for identifying the causes of a wide range of complex diseases of middle and old age^26^ | General resource description and imaging protocol | DOI: 10.1371/journal.pmed.1001779PMID: 25826379 |
| UK Biobank | The UK Biobank imaging enhancement of 100,000 participants: rationale, data collection, management and future directions^27^ | General resource description and imaging protocol | DOI: 10.1038/s41467-020-15948-9PMID: 32457287 |

Cohort design papers, profiles, protocols, and source-study methods publications are distinguished rather than uniformly called protocols. EDIS coverage is specific to the Chinese component in the mapped paper; Renji refers to the source methods for the controls. Cohort names, settings, and ascertainment are detailed in eTable 1.

#### eTable 5. Risk-Factor Ascertainment by Cohort

| **Cohort** | **BMI** | **High cholesterol** | **Hypertension** | **Diabetes** | **Smoking** |
| --- | --- | --- | --- | --- | --- |
| ALBION | Continuous height and weight [S] | A medical-history yes/no item [S] | A medical-history yes/no item [S] | A medical-history yes/no item [S] | A three-level status item [S] |
| BIOCIS | Not collected | A yes/no condition [S] | A yes/no condition [S] | A three-level condition item [S] | Not collected |
| CLAS | Measured height and weight at the medical examination [S] | A medical-history yes/no item [S] | A medical-history item [S] | A medical-history item [S] | Self-report history items [S] |
| EDIS | Not collected | A confirmed-condition yes/no item [S] | A confirmed-condition yes/no item [S] | A confirmed-condition yes/no item [S] | Self-report questionnaire [D] |
| Gothenburg H70 | Measured height and weight at the medical examination [C] | Measured analyte at the medical examination [C] | Measured blood pressure at the medical examination [C] | Self-report [D] | A self-report status item [S] |
| KLOSCAD | A continuous BMI value [S] | Not documented [U] | Not documented [U] | Physician-diagnosed history [D] | A quantity item (amount smoked per day) that cannot separate never from former smokers; not used [S] |
| MAS | Measured height and weight at the medical examination [S] | Not documented [U] | Doctor-diagnosed self-report or measured blood pressure [S] | Doctor-confirmed self-report [D] | Self-report questionnaire [S] |
| MYNAH | Measured at the clinic visit [S] | Measured analyte [D] | Derived flag [S] | Oral-glucose-based clinical classification [D] | Self-report questionnaire [D] |
| PATH | Not documented [U] | Total cholesterol above 6.2 mmol/L or triglycerides above 2.3 mmol/L [D] | Not documented [U] | A yes/no item [S] | Self-report questionnaire [S] |
| Renji | Not collected | Not collected | Not used | Not used | Not used |
| RISK | Not collected | Not collected | A diagnosis field [S] | A diagnosis field [S] | A status item [S] |
| SLAS | Measured [S] | Measured analyte with threshold 5.2 mmol/L [D] | Not documented [U] | Cohort-harmonised indicator; ascertainment not documented [U] | A status item [S] |
| TIGER | Continuous [S] | Self-report or medication use [D] | Self-report or medication use [D] | Self-report or medication use [D] | Self-report [D] |
| UK Biobank | Measured [D] | Non-HDL cholesterol, total (field 30690) minus HDL (field 30760), threshold 4.1 mmol/L, or lipid-lowering medication [D] | Mean of the two seated readings (fields 4080/4079) at least 140/90 mm Hg, or antihypertensive medication, or self-reported diagnosis [D] | Self-reported diagnosis (fields 2443/20002), or glucose-lowering medication, or HbA1c (field 30750) at least 48 mmol/mol [D] | Self-report [D] |

Ascertainment mode for the five reported vascular risk factors, read from each cohort’s original data documentation (variable and value labels, data dictionaries, and the TIGER coding book). D = documented: a dictionary, codebook, embedded label, or coding book states the mode. S = structural inference: not documented, but the variable's form is unambiguous (continuous height and weight with decimals = measured; a single yes/no history item = self-report or clinical history; a laboratory value with units = measured analyte; a medication item = medication-based), and the stated mode is an inference. U = not documented: neither, or a cohort composite indicator whose construction is not documented. C = confirmed by the cohort team. Not collected = no variable in the cohort dataset; Not used = an item exists but is not used in analysis. For MAS, Gothenburg, KLOSCAD, PATH and SLAS the hypertension and high-cholesterol indicators are the cohort-harmonised indicators from the COSMIC imaging dataset, which do not reproduce from any single raw self-report item (MAS: 94 of 112 discordant hypertension cases have measured blood pressure of at least 140/90 mm Hg); they are shown as U unless the underlying item is itself labelled. The Gothenburg H70 BMI, high-cholesterol and hypertension entries were confirmed by the Gothenburg H70 team in November 2026 (measured at the medical examination) and are marked C. For UK Biobank the hypertension, diabetes and high-cholesterol indicators were computed for this analysis from the named UK Biobank fields (eMethods 3) and are marked D on that basis. BMI is field 21001 at the imaging visit, smoking is field 20116 (baseline answer where the imaging-visit answer was missing) and alcohol is field 1558 (frequency only; daily or almost daily drinking = heavy). The primary UK Biobank hypertension indicator uses the mean of two seated readings. Continuous systolic and diastolic pressure are examined in separately labelled secondary analyses (eTable 25); those analyses must not be conflated with the primary binary hypertension models. Renji recorded no risk-factor status. SLAS clinical data are linked through the cohort’s participant number. KLOSCAD scans are linked to participants through the scan identifier (eMethods 1). KLOSCAD’s alcohol and current-depression items and PATH’s AUDIT alcohol items were mapped to the harmonised categories with explicit rules; KLOSCAD’s smoking item records the amount smoked per day only and cannot be mapped to never/former/current smoking status, so it was not used. Gothenburg H70 clinical data are linked through the cohort’s participant identifier and enter every model. TIGER high cholesterol is the cohort’s hyperlipidaemia indicator based on self-reported diagnosis or lipid-lowering medication (hlipid_gp2, supplied by the TIGER team in October 2026). It replaced the earlier medication-only indicator (med_cho), which raised TIGER high-cholesterol prevalence from 24.0% to 47.8%. PATH high cholesterol is the indicator in the COSMIC imaging dataset; its published harmonisation protocol defines it from wave-2 laboratory values as total cholesterol above 6.2 mmol/L or triglycerides above 2.3 mmol/L, with no medication or history criterion (Lin et al. 2024 Alzheimers Dement Diagn Assess Dis Monit, Supplementary Table 6), and it is marked D on that basis. The 27 PATH participants without a wave-2 cholesterol measurement, recorded as negative in that dataset, were set to missing.

Data completeness in the analytic sample. Participants: for Gothenburg H70, KLOSCAD, MAS, PATH and SLAS the analytic sample includes every participant in the cohort’s clinical dataset with recorded age and sex; 3398 participants were added (PATH 2170, MAS 569, Gothenburg H70 534, KLOSCAD 65, SLAS 60), 202 of them scanned participants absent from the consortium imaging dataset and 9 from the SLAS-III baseline dataset. Age and sex are read from the cohort variable that reproduces every participant’s value; where the imaging-visit age is not recorded the cohort's baseline age plus its median offset is used (PATH wave-1 age plus 4 years, 328 participants without a wave-2 record; MAS completed years at wave 1 plus 0.50; Gothenburg H70 age at the basic examination plus 0.190 years, 399 participants without an MRI date). 11 participants in the cohort datasets were not included because age or sex is not recorded (Gothenburg H70 7, KLOSCAD 2, MAS 0, PATH 1, SLAS 1). MAS current and former smoking are assigned from the last-month smoking item (coded no = 1, yes = 2); KLOSCAD BMI, APOE ε4 status, arrhythmia, and peripheral-vascular history are read from the cohort’s clinical records by participant identifier; SLAS-III participants are read from their baseline dataset; SLAS-I smoking and alcohol are mapped from the labelled SLAS-1 items with the SLAS-II rules. Values taken from the consortium imaging dataset were supplemented for other participants from the cohort’s own item where that item reproduced the existing values in at least 85% of participants with both (PATH cardiovascular disease 1.000; PATH hypertension 0.995; PATH BMI 1.000; PATH cardiovascular disease 0.901; Gothenburg H70 BMI 1.000; Gothenburg H70 stroke 1.000; Gothenburg H70 high cholesterol 0.883; KLOSCAD stroke 0.997; KLOSCAD cardiovascular disease 0.945; SLAS hypertension 1.000; SLAS stroke 1.000; SLAS cardiovascular disease 0.963; SLAS cardiovascular disease 1.000; SLAS hypertension 0.872; SLAS stroke 1.000); rules below that threshold were not applied and those values remain missing (PATH hypertension 0.819; PATH BMI 0.763; PATH high cholesterol 0.782), except KLOSCAD high cholesterol, which since December 2026 is derived from the cardiovascular-risk query at the earliest wave (total cholesterol ≥240 mg/dL, triglycerides ≥204 mg/dL, or a history of hypercholesterolaemia; agreement 0.821 with the consortium imaging dataset; 65 participants; lead-author decision). A December 2026 audit of every analysed variable against the delivered files added or corrected the following: UK Biobank alcohol (field 1558, 810 participants; not previously read); Gothenburg H70 APOE genotypes recorded in reversed allele order (32, 42 and 43; 179 participants); Gothenburg H70 cardiovascular disease now includes heart-attack history (24 participants); PATH BMI from the wave-2 weight variable that includes entries recorded in stone or pounds (308 participants); CLAS education from free-text entries and values of 21–25 years (30) and age from date of birth where the age field was blank (10); unknown codes previously recorded as no set to missing (CLAS hypertension 11 and diabetes 23, KLOSCAD diabetes 1, PATH smoking 3, ALBION current depression 3, and the blank Renji risk-factor fields, including alcohol); EDIS lacune counts (866) and 14 EDIS hippocampal volumes that had been dropped by a missing pipeline label; and PATH language from Spot-the-Word (eTable 12). Missing values were filled from the consortium imaging dataset where it agrees with the cohort's own values in at least 85% of participants with both (PATH stroke 0.958; MAS smoking 0.989); it was not used where agreement was lower (MAS hypertension 0.760; PATH alcohol 0.254; Gothenburg H70 physical activity 0.342). Imaging: each cohort’s WMH tables, identical to every analysed value wherever both hold one, provided whole-brain, periventricular and deep WMH for 177 scans (Gothenburg H70 78, KLOSCAD 65, PATH 33, SLAS 1) and 7 scans without structural measures; 46 SLAS values recorded on a log10 scale were replaced by the cohort’s volumes in cubic millimetres. The PVS harmonisation model was refitted with the ages (241) and sexes (134) of KLOSCAD scans corrected to the linked participant and extended to 254 further rated scans; 37 basal-ganglia and 4 centrum-semiovale counts changed by one. 72 further lacune ratings and 15 MYNAH FreeSurfer outputs whose identifiers contained a transcription error resolving to a unique clinical record were added; 1 CLAS scan without age or sex on its imaging record takes them from the clinical record. Not modelled: 22 MYNAH and 1 MAS scans whose identifiers match no clinical record; lacune ratings (KLOSCAD 2, MAS 6, Renji 3) and PVS ratings (KLOSCAD 44, MAS 5, Renji 3, SLAS 1) that belong to no participant in the analytic sample (KLOSCAD repeat scans, Renji patients); PATH scans from wave 1 only (a different time point from the wave-2 imaging analysed); KLOSCAD smoking (amount per day only); MAS APOE for participants outside the consortium imaging dataset (not recorded elsewhere); physical activity and anxiety (not analysis variables); MAS wave-1 WMH (56) and FreeSurfer (72) values present in the cohort files but absent from the consortium imaging dataset, treated as exclusions of the source processing pipeline; 6 UK Biobank WMH values and 1 KLOSCAD participant’s ratings without structural measures, which would require refitting the harmonisation.

#### eTable 6. Complete Primary Vascular Risk–Brain Association Results

| **Exposure** | **MRI outcome** | **N** | **Cohorts, No.** | **β or log ratio** | **95% CI** | ***I²*, %** | ***P* value** | ***q* value** |
| --- | --- | --- | --- | --- | --- | --- | --- | --- |
| Current smoking (vs never) | Lacune >= 1 (logistic) | 3073 | 7 | 0.592 | 0.170 to 1.015 | 8.4 | 0.006 | 0.071 |
| BMI (per unit) | BG-PVS >= 1 (logistic) | 2746 | 6 | −0.036 | −0.069 to −0.003 | 60.5 | 0.03 | 0.247 |
| Hypertension (yes vs no) | Lacune >= 1 (logistic) | 4642 | 8 | 0.355 | 0.004 to 0.706 | 42.9 | 0.05 | 0.285 |
| Heavy alcohol (vs moderate) | BG-PVS >= 1 (logistic) | 2323 | 6 | −0.192 | −0.404 to 0.020 | 0.0 | 0.08 | 0.362 |
| Diabetes (yes vs no) | Lacune >= 1 (logistic) | 4638 | 8 | 0.395 | 0.152 to 0.638 | 0.0 | 0.001 | 0.035 |
| Education (per year) | CSO-PVS >= 1 (logistic) | 3799 | 8 | 0.012 | −0.007 to 0.032 | 0.0 | 0.22 | 0.589 |
| Hypertension (yes vs no) | CSO-PVS >= 1 (logistic) | 3754 | 7 | 0.112 | −0.049 to 0.274 | 0.0 | 0.17 | 0.589 |
| Heavy alcohol (vs moderate) | Lacune >= 1 (logistic) | 2319 | 6 | −0.255 | −0.648 to 0.139 | 0.0 | 0.20 | 0.589 |
| Heavy alcohol (vs moderate) | CSO-PVS >= 1 (logistic) | 2323 | 6 | 0.033 | −0.237 to 0.303 | 16.6 | 0.81 | 0.848 |
| Current smoking (vs never) | CSO-PVS >= 1 (logistic) | 2336 | 6 | 0.181 | −0.196 to 0.559 | 0.0 | 0.35 | 0.694 |
| Education (per year) | BG-PVS >= 1 (logistic) | 3799 | 8 | 0.011 | −0.011 to 0.032 | 20.7 | 0.33 | 0.694 |
| BMI (per unit) | Lacune >= 1 (logistic) | 2742 | 6 | −0.016 | −0.059 to 0.026 | 15.3 | 0.45 | 0.813 |
| Diabetes (yes vs no) | BG-PVS >= 1 (logistic) | 3750 | 7 | −0.126 | −0.491 to 0.239 | 69.2 | 0.50 | 0.813 |
| BMI (per unit) | CSO-PVS >= 1 (logistic) | 2746 | 6 | −0.007 | −0.030 to 0.016 | 11.0 | 0.56 | 0.813 |
| Current depression (yes vs no), not interpreted | CSO-PVS >= 1 (logistic) | 3202 | 6 | 0.093 | −0.213 to 0.399 | 0.0 | 0.55 | 0.813 |
| APOE ε4 carrier | Lacune >= 1 (logistic) | 3289 | 7 | 0.021 | −0.273 to 0.315 | 0.0 | 0.89 | 0.890 |
| Diabetes (yes vs no) | CSO-PVS >= 1 (logistic) | 3750 | 7 | 0.044 | −0.173 to 0.260 | 0.0 | 0.69 | 0.848 |
| APOE ε4 carrier | CSO-PVS >= 1 (logistic) | 2628 | 6 | −0.059 | −0.264 to 0.147 | 0.0 | 0.58 | 0.813 |
| Current depression (yes vs no), not interpreted | Lacune >= 1 (logistic) | 4100 | 7 | 0.310 | −0.063 to 0.683 | 0.0 | 0.10 | 0.412 |
| Current depression (yes vs no), not interpreted | BG-PVS >= 1 (logistic) | 3202 | 6 | −0.056 | −0.367 to 0.255 | 18.2 | 0.73 | 0.848 |
| APOE ε4 carrier | BG-PVS >= 1 (logistic) | 2628 | 6 | −0.035 | −0.213 to 0.144 | 0.0 | 0.70 | 0.848 |
| Current smoking (vs never) | BG-PVS >= 1 (logistic) | 2336 | 6 | 0.059 | −0.359 to 0.478 | 33.5 | 0.78 | 0.848 |
| Hypertension (yes vs no) | BG-PVS >= 1 (logistic) | 3754 | 7 | 0.019 | −0.121 to 0.158 | 0.0 | 0.79 | 0.848 |
| Education (per year) | Lacune >= 1 (logistic) | 4687 | 9 | −0.021 | −0.057 to 0.016 | 33.1 | 0.26 | 0.634 |
| Current smoking (vs never) | Lacune count | 3073 | 7 | 0.385 | −0.015 to 0.785 | 0.0 | 0.06 | 0.377 |
| Hypertension (yes vs no) | Lacune count | 4369 | 7 | 0.450 | 0.107 to 0.794 | 38.5 | 0.01 | 0.164 |
| Hypertension (yes vs no) | Centrum-semiovale PVS count | 3754 | 7 | 0.170 | 0.012 to 0.328 | 0.0 | 0.04 | 0.280 |
| Hypertension (yes vs no) | Total PVS count | 3754 | 7 | 0.089 | 0.007 to 0.170 | 0.0 | 0.03 | 0.280 |
| Diabetes (yes vs no) | Lacune count | 4367 | 7 | 0.445 | 0.210 to 0.681 | 0.0 | <0.001 | 0.007 |
| Heavy alcohol (vs moderate) | Lacune count | 2097 | 4 | −0.380 | −0.815 to 0.055 | 0.0 | 0.09 | 0.461 |
| Hypertension (yes vs no) | Basal-ganglia PVS count | 3754 | 7 | 0.070 | −0.017 to 0.158 | 0.0 | 0.12 | 0.526 |
| Education (per year) | Centrum-semiovale PVS count | 3799 | 8 | 0.014 | −0.005 to 0.033 | 0.0 | 0.16 | 0.564 |
| BMI (per unit) | Basal-ganglia PVS count | 2746 | 6 | −0.013 | −0.032 to 0.005 | 49.8 | 0.15 | 0.564 |
| BMI (per unit) | Total PVS count | 2746 | 6 | −0.007 | −0.019 to 0.004 | 9.4 | 0.23 | 0.564 |
| Diabetes (yes vs no) | Centrum-semiovale PVS count | 3750 | 7 | −0.177 | −0.438 to 0.083 | 18.9 | 0.18 | 0.564 |
| Education (per year) | Total PVS count | 3799 | 8 | 0.008 | −0.006 to 0.023 | 38.5 | 0.26 | 0.564 |
| Heavy alcohol (vs moderate) | Basal-ganglia PVS count | 2323 | 6 | −0.076 | −0.194 to 0.041 | 0.0 | 0.20 | 0.564 |
| APOE ε4 carrier | Lacune count | 3098 | 6 | 0.098 | −0.203 to 0.399 | 0.0 | 0.52 | 0.972 |
| Education (per year) | Lacune count | 4414 | 8 | −0.011 | −0.052 to 0.030 | 42.3 | 0.59 | 0.972 |
| Heavy alcohol (vs moderate) | Total PVS count | 2323 | 6 | −0.081 | −0.216 to 0.054 | 20.3 | 0.24 | 0.564 |
| Current depression (yes vs no), not interpreted | Basal-ganglia PVS count | 3202 | 6 | 0.045 | −0.127 to 0.218 | 0.0 | 0.61 | 0.972 |
| APOE ε4 carrier | Basal-ganglia PVS count | 2628 | 6 | −0.034 | −0.143 to 0.074 | 0.0 | 0.53 | 0.972 |
| Current depression (yes vs no), not interpreted | Lacune count | 3837 | 6 | 0.206 | −0.155 to 0.567 | 0.0 | 0.26 | 0.564 |
| APOE ε4 carrier | Centrum-semiovale PVS count | 2628 | 6 | 0.039 | −0.157 to 0.236 | 0.0 | 0.70 | 0.972 |
| Current smoking (vs never) | Centrum-semiovale PVS count | 2336 | 6 | 0.080 | −0.372 to 0.532 | 27.7 | 0.73 | 0.972 |
| Diabetes (yes vs no) | Total PVS count | 3750 | 7 | −0.020 | −0.167 to 0.128 | 37.1 | 0.80 | 0.972 |
| Current depression (yes vs no), not interpreted | Centrum-semiovale PVS count | 3202 | 6 | −0.056 | −0.383 to 0.271 | 0.0 | 0.74 | 0.972 |
| BMI (per unit) | Centrum-semiovale PVS count | 2746 | 6 | −0.003 | −0.034 to 0.027 | 42.6 | 0.82 | 0.972 |
| Current smoking (vs never) | Total PVS count | 2336 | 6 | 0.005 | −0.277 to 0.287 | 49.0 | 0.97 | 0.972 |
| APOE ε4 carrier | Total PVS count | 2628 | 6 | −0.015 | −0.117 to 0.088 | 0.0 | 0.78 | 0.972 |
| Current smoking (vs never) | Basal-ganglia PVS count | 2336 | 6 | 0.021 | −0.250 to 0.291 | 36.0 | 0.88 | 0.972 |
| Current depression (yes vs no), not interpreted | Total PVS count | 3202 | 6 | 0.007 | −0.153 to 0.166 | 0.0 | 0.93 | 0.972 |
| Heavy alcohol (vs moderate) | Centrum-semiovale PVS count | 2323 | 6 | −0.050 | −0.336 to 0.235 | 28.1 | 0.73 | 0.972 |
| Diabetes (yes vs no) | Basal-ganglia PVS count | 3750 | 7 | 0.020 | −0.173 to 0.212 | 57.6 | 0.84 | 0.972 |
| Education (per year) | Basal-ganglia PVS count | 3799 | 8 | 0.000 | −0.012 to 0.011 | 8.2 | 0.95 | 0.972 |
| BMI (per unit) | Lacune count | 2637 | 5 | −0.002 | −0.061 to 0.057 | 49.7 | 0.95 | 0.972 |
| Hypertension (yes vs no) | Total grey-matter volume | 5159 | 11 | −0.071 | −0.107 to −0.035 | 0.1 | <0.001 | 0.002 |
| Education (per year) | Total grey-matter volume | 5203 | 12 | 0.011 | 0.004 to 0.018 | 48.0 | 0.001 | 0.008 |
| Heavy alcohol (vs moderate) | Total grey-matter volume | 2343 | 8 | −0.112 | −0.212 to −0.012 | 47.9 | 0.03 | 0.153 |
| Diabetes (yes vs no) | Total grey-matter volume | 5138 | 11 | −0.096 | −0.191 to −0.001 | 76.2 | 0.05 | 0.194 |
| Diabetes (yes vs no) | Cortical thickness | 4282 | 10 | −0.072 | −0.150 to 0.005 | 0.0 | 0.07 | 0.194 |
| Education (per year) | Cortical thickness | 4347 | 11 | 0.006 | −0.001 to 0.014 | 0.0 | 0.09 | 0.194 |
| Current depression (yes vs no), not interpreted | Cortical thickness | 3822 | 9 | −0.086 | −0.188 to 0.016 | 0.0 | 0.10 | 0.194 |
| Heavy alcohol (vs moderate) | Cortical thickness | 2339 | 8 | −0.081 | −0.175 to 0.013 | 0.0 | 0.09 | 0.194 |
| Current smoking (vs never) | Total grey-matter volume | 3325 | 9 | −0.066 | −0.149 to 0.017 | 18.4 | 0.12 | 0.216 |
| Current smoking (vs never) | Cortical thickness | 2618 | 8 | −0.089 | −0.248 to 0.070 | 24.3 | 0.27 | 0.394 |
| Hypertension (yes vs no) | Cortical thickness | 4303 | 10 | −0.058 | −0.159 to 0.042 | 60.2 | 0.26 | 0.394 |
| Current depression (yes vs no), not interpreted | Total grey-matter volume | 4677 | 10 | −0.041 | −0.144 to 0.062 | 55.5 | 0.44 | 0.538 |
| BMI (per unit) | Total grey-matter volume | 3272 | 9 | −0.003 | −0.010 to 0.004 | 40.2 | 0.40 | 0.532 |
| APOE ε4 carrier | Total grey-matter volume | 3620 | 9 | −0.019 | −0.071 to 0.033 | 19.0 | 0.47 | 0.539 |
| BMI (per unit) | Cortical thickness | 3267 | 9 | −0.002 | −0.010 to 0.006 | 0.0 | 0.66 | 0.703 |
| APOE ε4 carrier | Cortical thickness | 2967 | 8 | 0.014 | −0.107 to 0.135 | 46.5 | 0.82 | 0.822 |
| Diabetes (yes vs no) | Subcortical grey-matter volume | 4287 | 10 | −0.138 | −0.199 to −0.076 | 0.0 | <0.001 | <0.001 |
| Diabetes (yes vs no) | Thalamus volume | 4287 | 10 | −0.150 | −0.220 to −0.081 | 9.5 | <0.001 | <0.001 |
| BMI (per unit) | Amygdala volume | 3272 | 9 | 0.015 | 0.007 to 0.022 | 0.0 | <0.001 | 0.002 |
| Hypertension (yes vs no) | Accumbens volume | 4308 | 10 | −0.148 | −0.230 to −0.066 | 44.1 | <0.001 | 0.006 |
| Diabetes (yes vs no) | Putamen volume | 4287 | 10 | −0.146 | −0.231 to −0.062 | 17.9 | <0.001 | 0.009 |
| Education (per year) | Hippocampus volume | 5215 | 12 | 0.010 | 0.004 to 0.016 | 0.0 | <0.001 | 0.010 |
| Diabetes (yes vs no) | Hippocampus volume | 5150 | 11 | −0.128 | −0.213 to −0.042 | 41.2 | 0.003 | 0.030 |
| Education (per year) | Amygdala volume | 4352 | 11 | 0.010 | 0.003 to 0.017 | 0.0 | 0.004 | 0.032 |
| Heavy alcohol (vs moderate) | Subcortical grey-matter volume | 2343 | 8 | −0.098 | −0.171 to −0.025 | 0.0 | 0.009 | 0.055 |
| APOE ε4 carrier | Hippocampus volume | 3619 | 9 | −0.094 | −0.159 to −0.028 | 0.0 | 0.005 | 0.037 |
| Diabetes (yes vs no) | Accumbens volume | 4287 | 10 | −0.180 | −0.317 to −0.042 | 64.4 | 0.01 | 0.055 |
| APOE ε4 carrier | Amygdala volume | 2971 | 8 | −0.089 | −0.162 to −0.015 | 0.0 | 0.02 | 0.088 |
| Heavy alcohol (vs moderate) | Hippocampus volume | 2343 | 8 | −0.117 | −0.206 to −0.028 | 0.0 | 0.010 | 0.055 |
| Heavy alcohol (vs moderate) | Amygdala volume | 2343 | 8 | −0.082 | −0.235 to 0.072 | 52.4 | 0.30 | 0.598 |
| BMI (per unit) | Accumbens volume | 3272 | 9 | −0.013 | −0.024 to −0.001 | 43.5 | 0.03 | 0.124 |
| Education (per year) | Accumbens volume | 4352 | 11 | 0.007 | 0.000 to 0.014 | 0.0 | 0.06 | 0.238 |
| Current smoking (vs never) | Thalamus volume | 2621 | 8 | −0.108 | −0.221 to 0.006 | 5.9 | 0.06 | 0.238 |
| Education (per year) | Thalamus volume | 4352 | 11 | 0.009 | −0.002 to 0.019 | 58.6 | 0.11 | 0.377 |
| Heavy alcohol (vs moderate) | Accumbens volume | 2343 | 8 | −0.077 | −0.174 to 0.020 | 0.0 | 0.12 | 0.377 |
| Heavy alcohol (vs moderate) | Thalamus volume | 2343 | 8 | −0.111 | −0.228 to 0.006 | 40.2 | 0.06 | 0.238 |
| Current smoking (vs never) | Amygdala volume | 2621 | 8 | −0.099 | −0.222 to 0.023 | 0.0 | 0.11 | 0.377 |
| Current smoking (vs never) | Subcortical grey-matter volume | 2621 | 8 | −0.071 | −0.169 to 0.027 | 0.0 | 0.16 | 0.480 |
| Hypertension (yes vs no) | Caudate volume | 4308 | 10 | 0.036 | −0.019 to 0.091 | 0.1 | 0.20 | 0.521 |
| Hypertension (yes vs no) | Hippocampus volume | 5171 | 11 | −0.046 | −0.112 to 0.020 | 37.1 | 0.17 | 0.485 |
| Diabetes (yes vs no) | Amygdala volume | 4287 | 10 | −0.052 | −0.126 to 0.021 | 0.0 | 0.16 | 0.480 |
| Hypertension (yes vs no) | Thalamus volume | 4308 | 10 | −0.029 | −0.077 to 0.020 | 0.0 | 0.25 | 0.590 |
| BMI (per unit) | Thalamus volume | 3272 | 9 | 0.004 | −0.003 to 0.012 | 19.6 | 0.25 | 0.590 |
| Heavy alcohol (vs moderate) | Putamen volume | 2343 | 8 | −0.045 | −0.133 to 0.044 | 0.0 | 0.32 | 0.598 |
| BMI (per unit) | Subcortical grey-matter volume | 3272 | 9 | 0.004 | −0.003 to 0.010 | 10.4 | 0.27 | 0.596 |
| Hypertension (yes vs no) | Pallidum volume | 4308 | 10 | 0.033 | −0.030 to 0.096 | 19.2 | 0.30 | 0.598 |
| Current smoking (vs never) | Accumbens volume | 2621 | 8 | −0.089 | −0.236 to 0.058 | 20.6 | 0.24 | 0.590 |
| APOE ε4 carrier | Caudate volume | 2971 | 8 | 0.035 | −0.037 to 0.107 | 0.0 | 0.34 | 0.598 |
| Current smoking (vs never) | Hippocampus volume | 3337 | 9 | −0.059 | −0.177 to 0.059 | 18.3 | 0.32 | 0.598 |
| Education (per year) | Putamen volume | 4352 | 11 | 0.005 | −0.007 to 0.017 | 56.6 | 0.39 | 0.664 |
| Diabetes (yes vs no) | Caudate volume | 4287 | 10 | −0.040 | −0.121 to 0.040 | 12.3 | 0.33 | 0.598 |
| APOE ε4 carrier | Pallidum volume | 2971 | 8 | 0.041 | −0.030 to 0.113 | 0.0 | 0.26 | 0.590 |
| Current depression (yes vs no), not interpreted | Pallidum volume | 3827 | 9 | −0.048 | −0.148 to 0.052 | 0.0 | 0.35 | 0.601 |
| BMI (per unit) | Hippocampus volume | 3272 | 9 | 0.004 | −0.006 to 0.014 | 40.7 | 0.45 | 0.732 |
| APOE ε4 carrier | Putamen volume | 2971 | 8 | 0.035 | −0.036 to 0.106 | 0.0 | 0.33 | 0.598 |
| Heavy alcohol (vs moderate) | Pallidum volume | 2343 | 8 | −0.009 | −0.097 to 0.080 | 0.0 | 0.85 | 0.921 |
| Education (per year) | Subcortical grey-matter volume | 4352 | 11 | 0.005 | −0.009 to 0.019 | 79.1 | 0.50 | 0.746 |
| Hypertension (yes vs no) | Amygdala volume | 4308 | 10 | −0.018 | −0.073 to 0.038 | 0.0 | 0.53 | 0.776 |
| BMI (per unit) | Caudate volume | 3272 | 9 | −0.004 | −0.014 to 0.007 | 38.9 | 0.50 | 0.746 |
| Diabetes (yes vs no) | Pallidum volume | 4287 | 10 | −0.034 | −0.131 to 0.064 | 37.0 | 0.50 | 0.746 |
| APOE ε4 carrier | Thalamus volume | 2971 | 8 | −0.022 | −0.085 to 0.041 | 0.0 | 0.50 | 0.746 |
| Heavy alcohol (vs moderate) | Caudate volume | 2343 | 8 | −0.019 | −0.132 to 0.094 | 23.5 | 0.74 | 0.921 |
| BMI (per unit) | Pallidum volume | 3272 | 9 | 0.002 | −0.006 to 0.011 | 17.6 | 0.61 | 0.866 |
| Current smoking (vs never) | Pallidum volume | 2621 | 8 | −0.024 | −0.148 to 0.099 | 4.6 | 0.70 | 0.921 |
| Current smoking (vs never) | Caudate volume | 2621 | 8 | 0.032 | −0.151 to 0.215 | 54.9 | 0.73 | 0.921 |
| Education (per year) | Caudate volume | 4352 | 11 | 0.002 | −0.011 to 0.015 | 65.5 | 0.76 | 0.921 |
| APOE ε4 carrier | Accumbens volume | 2971 | 8 | −0.025 | −0.154 to 0.103 | 56.0 | 0.70 | 0.921 |
| Current depression (yes vs no), not interpreted | Subcortical grey-matter volume | 3827 | 9 | 0.016 | −0.089 to 0.121 | 25.8 | 0.76 | 0.921 |
| Hypertension (yes vs no) | Putamen volume | 4308 | 10 | 0.010 | −0.064 to 0.085 | 39.0 | 0.79 | 0.921 |
| Current depression (yes vs no), not interpreted | Accumbens volume | 3827 | 9 | −0.017 | −0.118 to 0.084 | 0.0 | 0.74 | 0.921 |
| Current depression (yes vs no), not interpreted | Hippocampus volume | 4688 | 10 | −0.019 | −0.143 to 0.105 | 41.3 | 0.77 | 0.921 |
| BMI (per unit) | Putamen volume | 3272 | 9 | −0.001 | −0.013 to 0.010 | 51.2 | 0.82 | 0.921 |
| Current depression (yes vs no), not interpreted | Thalamus volume | 3827 | 9 | −0.008 | −0.132 to 0.116 | 38.7 | 0.90 | 0.934 |
| APOE ε4 carrier | Subcortical grey-matter volume | 2971 | 8 | −0.006 | −0.065 to 0.053 | 0.0 | 0.83 | 0.921 |
| Current depression (yes vs no), not interpreted | Amygdala volume | 3827 | 9 | 0.010 | −0.089 to 0.108 | 0.0 | 0.85 | 0.921 |
| Hypertension (yes vs no) | Subcortical grey-matter volume | 4308 | 10 | −0.002 | −0.048 to 0.043 | 0.0 | 0.92 | 0.934 |
| Current depression (yes vs no), not interpreted | Caudate volume | 3827 | 9 | −0.010 | −0.108 to 0.087 | 0.0 | 0.84 | 0.921 |
| Current smoking (vs never) | Putamen volume | 2621 | 8 | −0.007 | −0.166 to 0.153 | 39.0 | 0.93 | 0.934 |
| Current depression (yes vs no), not interpreted | Putamen volume | 3827 | 9 | −0.006 | −0.128 to 0.116 | 22.2 | 0.92 | 0.934 |
| Education (per year) | Pallidum volume | 4352 | 11 | 0.001 | −0.011 to 0.012 | 56.0 | 0.93 | 0.934 |
| Hypertension (yes vs no) | Deep WMH | 3680 | 7 | 0.233 | 0.146 to 0.320 | 39.9 | <0.001 | <0.001 |
| Hypertension (yes vs no) | Whole-brain WMH | 3680 | 7 | 0.222 | 0.119 to 0.325 | 59.0 | <0.001 | <0.001 |
| Hypertension (yes vs no) | Periventricular WMH | 3680 | 7 | 0.207 | 0.106 to 0.309 | 58.0 | <0.001 | <0.001 |
| Diabetes (yes vs no) | Periventricular WMH | 3675 | 7 | 0.188 | 0.098 to 0.277 | 6.3 | <0.001 | <0.001 |
| Diabetes (yes vs no) | Whole-brain WMH | 3675 | 7 | 0.182 | 0.091 to 0.273 | 9.0 | <0.001 | <0.001 |
| Heavy alcohol (vs moderate) | Whole-brain WMH | 2265 | 6 | 0.113 | −0.003 to 0.230 | 20.4 | 0.06 | 0.084 |
| Education (per year) | Periventricular WMH | 3724 | 8 | −0.017 | −0.029 to −0.006 | 39.8 | 0.003 | 0.009 |
| Heavy alcohol (vs moderate) | Periventricular WMH | 2265 | 6 | 0.114 | −0.006 to 0.235 | 23.8 | 0.06 | 0.084 |
| Current smoking (vs never) | Periventricular WMH | 2299 | 6 | 0.212 | 0.068 to 0.356 | 0.0 | 0.004 | 0.011 |
| Education (per year) | Whole-brain WMH | 3724 | 8 | −0.018 | −0.029 to −0.006 | 40.9 | 0.003 | 0.009 |
| Education (per year) | Deep WMH | 3724 | 8 | −0.017 | −0.027 to −0.006 | 31.8 | 0.003 | 0.009 |
| APOE ε4 carrier | Periventricular WMH | 2631 | 6 | 0.100 | 0.019 to 0.180 | 0.0 | 0.02 | 0.028 |
| APOE ε4 carrier | Whole-brain WMH | 2631 | 6 | 0.101 | 0.021 to 0.182 | 0.0 | 0.01 | 0.028 |
| APOE ε4 carrier | Deep WMH | 2631 | 6 | 0.097 | 0.014 to 0.179 | 0.0 | 0.02 | 0.038 |
| Current smoking (vs never) | Whole-brain WMH | 2299 | 6 | 0.182 | 0.037 to 0.327 | 0.0 | 0.01 | 0.028 |
| Heavy alcohol (vs moderate) | Deep WMH | 2265 | 6 | 0.093 | −0.004 to 0.191 | 0.0 | 0.06 | 0.084 |
| Diabetes (yes vs no) | Deep WMH | 3675 | 7 | 0.123 | 0.026 to 0.220 | 13.9 | 0.01 | 0.028 |
| BMI (per unit) | Periventricular WMH | 2679 | 6 | 0.014 | −0.001 to 0.029 | 63.6 | 0.06 | 0.084 |
| BMI (per unit) | Deep WMH | 2679 | 6 | 0.014 | −0.003 to 0.032 | 70.5 | 0.11 | 0.132 |
| Current smoking (vs never) | Deep WMH | 2299 | 6 | 0.130 | −0.020 to 0.280 | 0.0 | 0.09 | 0.112 |
| BMI (per unit) | Whole-brain WMH | 2679 | 6 | 0.014 | −0.004 to 0.031 | 72.5 | 0.13 | 0.143 |
| Current depression (yes vs no), not interpreted | Deep WMH | 3199 | 6 | 0.024 | −0.092 to 0.139 | 0.0 | 0.68 | 0.747 |
| Current depression (yes vs no), not interpreted | Whole-brain WMH | 3199 | 6 | 0.008 | −0.103 to 0.120 | 0.0 | 0.88 | 0.920 |
| Current depression (yes vs no), not interpreted | Periventricular WMH | 3199 | 6 | −0.002 | −0.114 to 0.109 | 0.0 | 0.97 | 0.967 |

All 160 rows in the original 5 correction families are shown, including nonsignificant findings. Continuous-outcome coefficients are in within-cohort SD units per stated exposure contrast; binary-CSVD coefficients are log odds ratios and count coefficients are log rate ratios. Depression rows remain in the computational families but are not clinically interpreted. The source includes one nonsignificant four-cohort alcohol–lacune-count estimate; single-cohort pipeline estimates were not included in these families. Models adjust for age, sex, and education (omitting education when it is the exposure), with eTIV for WMH and volume outcomes. N and contributing cohorts are model-specific. The displayed q column is the primary outcome-type correction; alternative regroupings are not used.

#### eTable 7. Risk–Cognition Association Results (Supplementary Context)

| **Exposure** | **Cognitive outcome** | **N** | **Cohorts, No.** | **β** | **95% CI** | ***I²*, %** | ***P* value** | ***q* value** |
| --- | --- | --- | --- | --- | --- | --- | --- | --- |
| Education (per year) | Screening-based global cognition | 11394 | 13 | 0.100 | 0.082 to 0.118 | 91.2 | <0.001 | <0.001 |
| Diabetes (yes vs no) | Processing speed | 7930 | 9 | −0.239 | −0.302 to −0.176 | 0.0 | <0.001 | <0.001 |
| Current depression (yes vs no), not interpreted | Screening-based global cognition | 10090 | 10 | −0.271 | −0.346 to −0.196 | 0.0 | <0.001 | <0.001 |
| Current depression (yes vs no), not interpreted | Memory | 9516 | 10 | −0.196 | −0.281 to −0.111 | 9.1 | <0.001 | <0.001 |
| Diabetes (yes vs no) | Executive function | 9493 | 9 | −0.196 | −0.298 to −0.094 | 62.0 | <0.001 | <0.001 |
| Diabetes (yes vs no) | Memory | 10236 | 10 | −0.116 | −0.177 to −0.054 | 18.0 | <0.001 | <0.001 |
| Diabetes (yes vs no) | Screening-based global cognition | 10946 | 11 | −0.090 | −0.141 to −0.039 | 0.6 | <0.001 | 0.001 |
| Hypertension (yes vs no) | Processing speed | 7638 | 10 | −0.105 | −0.176 to −0.035 | 43.8 | 0.003 | 0.009 |
| Current depression (yes vs no), not interpreted | Executive function | 8855 | 9 | −0.162 | −0.277 to −0.046 | 29.2 | 0.006 | 0.014 |
| Hypertension (yes vs no) | Screening-based global cognition | 10944 | 12 | −0.041 | −0.081 to −0.002 | 0.0 | 0.04 | 0.083 |
| Hypertension (yes vs no) | Executive function | 9475 | 10 | −0.076 | −0.152 to 0.001 | 58.0 | 0.05 | 0.099 |
| APOE4 carrier | Screening-based global cognition | 6437 | 9 | −0.060 | −0.121 to 0.002 | 5.5 | 0.06 | 0.100 |
| Heavy alcohol (vs moderate) | Memory | 5222 | 7 | 0.061 | −0.012 to 0.135 | 0.0 | 0.10 | 0.165 |
| APOE4 carrier | Memory | 6613 | 9 | −0.054 | −0.135 to 0.027 | 38.0 | 0.19 | 0.270 |
| Heavy alcohol (vs moderate) | Executive function | 5033 | 6 | 0.049 | −0.045 to 0.142 | 25.5 | 0.31 | 0.378 |
| Hypertension (yes vs no) | Memory | 10197 | 11 | −0.025 | −0.066 to 0.016 | 0.0 | 0.24 | 0.313 |
| Heavy alcohol (vs moderate) | Screening-based global cognition | 4968 | 7 | 0.059 | −0.013 to 0.131 | 0.0 | 0.11 | 0.165 |
| Current smoking (vs never) | Executive function | 6792 | 9 | 0.033 | −0.044 to 0.110 | 3.3 | 0.40 | 0.447 |
| BMI (per unit) | Screening-based global cognition | 8634 | 9 | 0.002 | −0.003 to 0.007 | 0.0 | 0.37 | 0.434 |
| Current smoking (vs never) | Screening-based global cognition | 7915 | 10 | −0.032 | −0.143 to 0.079 | 46.4 | 0.57 | 0.603 |
| Current smoking (vs never) | Memory | 7378 | 10 | −0.010 | −0.081 to 0.061 | 0.0 | 0.78 | 0.781 |

The implemented correction family contains 21 tests, not 18. This risk–cognition stream is unaffected by the WMH exclusion; its original q values are unchanged. Three depression comparisons are excluded from substantive interpretation because ascertainment was not comparable; retaining them in the correction avoids changing multiplicity adjustment after inspection of results. Of 10 significant rows, 7 nondepression associations are interpreted. Global cognition is screening-based in these association models. In these models, diabetes was associated with lower global cognition, memory, processing speed and executive function, and hypertension with lower global cognition and processing speed; BMI was not associated with global cognition (q = 0.49). These associations were estimated within the first objective as originally implemented. In revision they were moved from the main text to this table as context, because associations of vascular risk factors with cognition are well established; their correction family and q values are unchanged.

#### eTable 8. Whole-Brain WMH Measurement Provenance by Cohort

| **Cohort** | **WMH measurement pipeline** | **Harmonisation applied** | **n contributing whole-brain WMH** | **Ethnoracial groups present** |
| --- | --- | --- | --- | --- |
| Gothenburg H70 | UBO Detector | ComBat location-scale | 742 | White |
| MAS | UBO Detector | ComBat location-scale | 468 | White |
| PATH | UBO Detector | ComBat location-scale | 390 | White; descriptive others |
| KLOSCAD | UBO Detector | ComBat location-scale | 275 | East Asian |
| RISK (CU-RISK) | UBO Detector | ComBat location-scale | 795 | East Asian |
| SLAS | UBO Detector | ComBat location-scale | 216 | East Asian; South Asian; Southeast Asian |
| Renji | UBO Detector | None; native scale | 43 | East Asian |
| BIOCIS | CAT12 | None; native scale | 146 | East Asian |
| EDIS | Manual millilitre rating | None; native scale | 865 | East Asian; South Asian; Southeast Asian |
| UK Biobank | UBO Detector (applied separately, in-house, to the matched extract for the companion UK Biobank analysis) | None; native scale | 669 | White; East Asian; South Asian; Black |
| Total | 4 pipelines | 2886 ComBat-harmonised | 4609 |  |

WMH quantification was not uniform across contributing cohorts. UBO Detector was used in seven cohorts (2929 participants in total, of which 2886 met the criteria for ComBat location-scale harmonisation), UBO Detector applied separately, in-house, to the UK Biobank matched extract for the companion analysis (Husein et al., manuscript in submission; pooled with the other UBO Detector cohorts in the risk factor–brain models), a manual millilitre rating in EDIS, and a CAT12-derived measure in BIOCIS. Whole-brain WMH values were standardised within cohort; the additive group-profile models included cohort. Risk–MRI pooling was pipeline-stratified, while brain–cognition pooling combined pipelines. Standardisation does not remove differences in transformation shape or measurement reliability. Differences in measurement reliability between manual and automated methods are not removed by this design. Thirteen CU-RISK WMH measurements that failed visual quality control (segmentation failure) are excluded from these counts; other data from those participants remain eligible. The 80 CU-RISK participants recorded by the cohort as not included in the study (16 of them with WMH) are also excluded; the harmonisation was not refitted after their removal. Quality-control diagnostics are recorded in eTable 9.

#### eTable 9. Data Quality-Control Diagnostics and Their Effect on Reported Estimates

| **Item** | **Cohort** | **Detail** | **Effect on reported estimates** | **Disposition** |
| --- | --- | --- | --- | --- |
| Non-binary values in binary risk-factor fields | BIOCIS | The value 2 occurs in hypertension (n = 2), diabetes (n = 4) and high cholesterol (n = 7); its meaning is not documented | This diagnostic used the earlier analytic sample. The Aim 1 models retain only values 0 and 1 and set all others to missing, so these observations never entered the models. Treating 2 as 1 in a diagnostic refit changed contrasts by at most 0.0002 SD | Not resolvable from the cohort dataset, which has no code book; the records are set to missing in every model, so no estimate depends on their meaning |
| CU-RISK WMH quality-control exclusion | CU-RISK | Thirteen participants had WMH measurements that failed visual quality control because of segmentation failure; 795 other CU-RISK participants had eligible whole-brain WMH after the further exclusion of 80 participants not included in the study. | After WMH-specific exclusion and restandardisation, primary risk–MRI FDR-significant results decreased from 31 to 30: diabetes–deep WMH changed from q = 0.04994 to 0.05027. Headline hypertension–WMH and WMH–cognition estimates changed slightly; group WMH contrasts changed by less than 0.002 SD. | Flagged WMH measurements excluded; other data retained; harmonisation not refitted. Applies to the primary and profile results. |
| Zeros recorded for absent measurements in cohort risk-factor fields | Renji, SLAS, PATH, ALBION | Nine cohort-by-variable cells have no within-cohort variance because absent measurements were recorded as zeros; the cohorts collected no data for these fields | In an earlier diagnostic, recoding these zeros to missing changed contrasts by at most 0.0014 SD and altered no inference | The recode is applied in analysis; cohort datasets are unchanged |
| Implausible extreme WMH values | EDIS | Native WMH ranges up to 643,802 mm³, and 17 participants are recorded as exactly zero | In an earlier diagnostic, excluding the highest 0.5% of EDIS values changed the White versus South Asian WMH contrast from 0.275 to 0.270 SD; it was not repeated after the CU-RISK exclusion | Retained; the values cannot be adjudicated from the cohort dataset, and the sensitivity exclusion bounds their influence |
| Out-of-range age value | ALBION | One record carries an age of 3 years alongside 16 years of education; it is the third of three assessment records for that participant | None. The record is removed by the deduplication step and is absent from the analytic sample of 12,752; a diagnostic exclusion changed no estimate | Removed by deduplication; the ALBION age range is not reported in the descriptive tables (footnote to eTable 2) |
| Scan-to-participant key confirmed | KLOSCAD | Clinical and imaging records used separate identifier schemes; scans are linked through the scan identifier (one scan per participant). Under this linkage, recorded sex does not predict intracranial volume (male/female ratio 0.995; unexplained); BMI (93 scans) and APOE genotype (182) in the consortium imaging dataset match the clinical values of the linked participant in every case. | KLOSCAD contributes to eligible models through the confirmed link; contributions vary by measure and model-fitting eligibility. | Linked through the confirmed key (Methods); the sex and intracranial-volume pattern is disclosed (Limitations). |
| Visual quality-control failures retained in volumetric models | PATH | Five Wave 2 reconstructions failed visual quality review (fsqc): their cortical thickness was set missing, but their subcortical and global FreeSurfer volumes and intracranial volume were retained (413 scans, 408 with thickness) and enter the risk factor–brain models (PATH complete cases 366, or 361 without them) | A separate PATH diagnostic excludes those five reconstructions from FreeSurfer-derived measures: the hypertension–deep WMH estimate changes from 0.229 to 0.232 SD. The diabetes–putamen estimate changes from −0.141 to −0.143 SD. FDR correction was not recomputed for this diagnostic. | Volumes retained in the primary analysis; cortical thickness set to missing for the five reconstructions. The alternative diagnostic is reported to the extent available. |

The table reports the scope and measured effect of each source-quality diagnostic. These sensitivity checks apply to the models described in each row and are not evidence that every potential processing issue is negligible. The implemented exclusion and model-fitting rules are described in eMethods 4 and 5.

#### eTable 10. Imaging Processing and Scan Inventory by Cohort

| **Cohort** | **Structural volume pipeline** | **Pipeline version** | **Volume outcomes contributed** | **Source reconstructions with thickness, n** | **PVS source records, n** | **Lacune source records, n** |
| --- | --- | --- | --- | --- | --- | --- |
| ALBION | FreeSurfer; ComBat-GAM harmonised | not recorded | 5 of 5 | 25 | not contributing | not contributing |
| BIOCIS | CAT12; native scale | not recorded | 2 of 5 | none | not contributing | not contributing |
| CLAS | FreeSurfer; ComBat-GAM harmonised | not recorded | 5 of 5 | 257 | not contributing | not contributing |
| EDIS | FreeSurfer; gross volumes, native scale | not recorded | 3 of 5 | none | not contributing | 866 (cohort rating) |
| Gothenburg H70 | FreeSurfer; ComBat-GAM harmonised | 7.1.0 (verified from the FreeSurfer output of all 739 reconstructions; build stamp not retained); quality-control reports not retained | 5 of 5 | 739 | 733 | 734 |
| KLOSCAD | FreeSurfer; ComBat-GAM harmonised | 7.1.0 (verified from the FreeSurfer output of all 318 reconstructions; build stamp not retained); quality-control reports not retained | 5 of 5 | 318 | 274 | 317 |
| MAS | FreeSurfer; ComBat-GAM harmonised | not recorded (thickness file labelled FS7p1) | 5 of 5 | 464 | 536 | 524 |
| MYNAH | FreeSurfer; ComBat-GAM harmonised | not recorded | 5 of 5 | 104 | not contributing | not contributing |
| PATH | FreeSurfer; ComBat-GAM harmonised | 7.1.0, build 20200511-813297b (verified for 413 completed reconstructions; 1 failed reconstruction excluded); fsqc v2.1.6 quality control | 5 of 5 | 408 | 414 | 414 |
| Renji | FreeSurfer; ComBat-GAM harmonised | not recorded | 5 of 5 | 43 | 43 | 43 |
| RISK (CU-RISK) | FreeSurfer; ComBat-GAM harmonised | not recorded | 5 of 5 | 849 | 817 | 849 |
| SLAS | FreeSurfer; ComBat-GAM harmonised | 7.1.0 (verified from the FreeSurfer output of all 215 reconstructions; build stamp not retained); quality-control reports not retained | 5 of 5 | 215 | 212 | 218 |
| TIGER | FreeSurfer; ComBat-GAM harmonised | not recorded | 5 of 5 | 259 | not contributing | not contributing |
| UK Biobank | FreeSurfer (UK Biobank imaging pipeline) | UK Biobank imaging pipeline (version not recorded) | 5 of 5 | 811 | 815 | 817 |

This table inventories the imaging and reconstruction sources, not the model-specific participant samples. Some source records are repeats or fall outside the analytic sample; for example, KLOSCAD has 318 reconstructions and 317 rated lacune records, whereas 275 linked participants have lacune counts in the association models. Source counts must not be substituted for analytic denominators. All 8 PVS-contributing cohorts also provided lacune ratings, and EDIS provided cohort-rated lacune counts without PVS. CU-RISK source counts include the 20 imaged participants among the 80 excluded as not included in the study. The four centrally reconstructed cohorts used FreeSurfer 7.1.0; for other cohorts the version is reported as recorded and not inferred. WMH provenance is in eTable 8 and current rated-count coverage in eTable 11.

#### eTable 11. Lacune Prevalence by Cohort Under the Two Central Rating Exercises and the EDIS Cohort Rating

| **Cohort** | **Participants with a rated lacune count** | **Participants with >=1 lacune** | **Prevalence, %** | **Sum of recorded lacune counts** | **Rating** |
| --- | --- | --- | --- | --- | --- |
| Gothenburg | 734 | 76 | 10.4 | 115 | single primary rater, STRIVE-based protocol; either-rater rule on the 120 re-rated scans, every identified lacune radiologist-verified |
| KLOSCAD | 275 | 17 | 6.2 | 19 | single primary rater, STRIVE-based protocol; either-rater rule on the 120 re-rated scans, every identified lacune radiologist-verified |
| MAS | 524 | 33 | 6.3 | 48 | single primary rater, STRIVE-based protocol; either-rater rule on the 120 re-rated scans, every identified lacune radiologist-verified |
| PATH | 414 | 30 | 7.2 | 43 | single primary rater, STRIVE-based protocol; either-rater rule on the 120 re-rated scans, every identified lacune radiologist-verified |
| RISK | 829 | 78 | 9.4 | 91 | single primary rater, STRIVE-based protocol; either-rater rule on the 120 re-rated scans, every identified lacune radiologist-verified |
| Renji | 43 | 7 | 16.3 | 8 | single primary rater, STRIVE-based protocol; either-rater rule on the 120 re-rated scans, every identified lacune radiologist-verified |
| SLAS | 218 | 12 | 5.5 | 19 | single primary rater, STRIVE-based protocol; either-rater rule on the 120 re-rated scans, every identified lacune radiologist-verified |
| UK Biobank | 817 | 43 | 5.3 | 48 | same primary rater; STRIVE-2 de novo rating for the companion UK Biobank analysis; two-rater review (kappa 0.721) and radiologist validation |
| EDIS | 866 | 152 | 17.6 | 222 | cohort radiologists (rater not recorded), STRIVE criteria (Hilal et al. 2017); not part of the central rating exercises; EDIS has no PVS ratings |

Descriptive lacune coverage in the imaging sample, before model-specific complete-case restriction. KLOSCAD had 275 participant records: 258 with count 0, 16 with count 1, and 1 with count 3, giving 17 participants with lacune presence (6.2%) and a recorded count sum of 19. The complete KLOSCAD rating set contained 319 scans, 20 positive scans, and a count sum of 22; the imaging sample excluded 42 repeat scans and 2 other records. Scan totals and participant totals are not interchangeable. CU-RISK excludes the 80 participants not included in the study. EDIS counts were graded by the cohort’s raters under STRIVE criteria outside the central exercises (eMethods 4). Other rows retain their previously reported coverage and source-rating totals. The count column is a sum of recorded counts, not independently verified unique lesions: the seven-cohort combined count can sum positive raters’ counts without lesion-level deduplication (eMethods 4). UK Biobank used a separate STRIVE-2 exercise. Identified lesions were radiologist verified; that does not establish uniqueness of a summed count.

#### eTable 12. Cognitive Instruments by Cohort and Domain

| **Cohort** | **Global screening score** | **Memory** | **Language** | **Processing speed** | **Executive function** |
| --- | --- | --- | --- | --- | --- |
| ALBION | MMSE | Word-list learning, long-delay recall | ACE-III fluency (letter and animal combined) | Trail Making Test A, time | Trail Making Test B, time |
| BIOCIS | MoCA (age-adjusted) | — | — | — | — |
| CLAS | MMSE | Auditory Verbal Learning Test, long-delay recall | Verbal fluency, trial 1 | — | Digit span backward |
| EDIS | MMSE | Word-list delayed recall | Animal fluency | Symbol Digit Modalities Test | Frontal Assessment Battery |
| Gothenburg H70 | MMSE (handicap-excluded summary score) | Supra-span word memory (BUS II) | Animal fluency | Figure identification (PSIF) | Digit span backward |
| KLOSCAD | MMSE-DS | CERAD-K word-list recall | Animal fluency | Trail Making Test A, time | Trail Making Test B, time |
| MAS | MMSE (wave 1) | Rey Auditory Verbal Learning Test, long-delay recall | Animal fluency | Digit Symbol (WAIS) | Trail Making Test B, time |
| MYNAH | CSI’D’ cognitive total (10/66 battery; no MMSE) | Word-list delayed recall | Animal fluency | — | — |
| PATH | MMSE | Word-list delayed recall | Spot-the-Word (wave 1) | Symbol Digit Modalities Test | Digit span backward |
| CU-RISK | MMSE | — | — | Symbol Digit Modalities Test (correct responses) | — |
| Renji | MMSE | Auditory Verbal Learning Test, long-delay recall | Verbal fluency | Trail Making Test A, time | Trail Making Test B, time |
| SLAS | MMSE | Rey Auditory Verbal Learning Test, delayed recall | Animal fluency | Trail Making Test A, time (SLAS-I); Colour Trails Test 1, time (SLAS-II) | Trail Making Test B, time (SLAS-I); Colour Trails Test 2, time (SLAS-II) |
| TIGER | MoCA (no MMSE administered) | Logical Memory, delayed recall | Category fluency (fruit, fish, and vegetables; summed) | Trail Making Test A, time | Trail Making Test B, time |
| UK Biobank | — (no screening test) | Numeric memory (touchscreen) | — | Trail Making A (touchscreen), time | Trail Making B (touchscreen), time |

Instrument used for each domain, as extracted by the study pipeline from each cohort’s source file and standardised following the COSMIC procedure (Lipnicki et al. 2019 PLoS Med; Lin et al. 2024 Alzheimers Dement Diagn Assess Dis Monit): within each cohort and domain, raw scores were rank-normal transformed, winsorised at ±3 SD, regressed on age, sex, and education, centred at the common COSMIC reference point (age 72.7 years, 9.0 years of education, 42% men), and divided by the residual SD; timed tests (Trail Making and Colour Trails) were sign-reversed so that higher scores denote better performance. The consortium’s canonical domain instruments are the MMSE, delayed word-list recall, animal (semantic) fluency, Trail Making Test A, and Trail Making Test B; cohort-specific substitutes are listed as administered. —, no test for that domain in the delivered data, so the cohort does not contribute to that domain’s models (CLAS and MYNAH lack a processing-speed test; MYNAH and CU-RISK lack an executive test; PATH administered no fluency test at the wave used, so its language score is Spot-the-Word, a lexical-decision vocabulary test; UK Biobank has no screening test and no language test; BIOCIS and CU-RISK have no memory or language test). A second screening test (MoCA in CLAS, EDIS, CU-RISK, and Renji) was extracted but not analysed. The screening-based global score is used in the two-stage association models; group profiles use the three-domain composite of the memory, processing-speed, and executive-function scores (eMethods 3). Abbreviations: ACE-III, Addenbrooke’s Cognitive Examination III; BUS, Bus Memory Test; CERAD-K, Consortium to Establish a Registry for Alzheimer’s Disease, Korean version; CSI’D’, Community Screening Instrument for Dementia; MMSE, Mini-Mental State Examination; MMSE-DS, MMSE for Dementia Screening; MoCA, Montreal Cognitive Assessment; PSIF, figure identification test; WAIS, Wechsler Adult Intelligence Scale.

#### eTable 13. Primary Multiplicity Framework

| **Analysis** | **Original test family** | **Tests, No.** | ***q* < 0.05, No.** |
| --- | --- | --- | --- |
| Risk–MRI | Binary CSVD measures | 24 | 1 |
| Risk–MRI | CSVD counts | 32 | 1 |
| Risk–MRI | Cortical measures | 16 | 2 |
| Risk–MRI | Subcortical volumes | 64 | 9 |
| Risk–MRI | WMH volumes | 24 | 14 |
| Brain–cognition | Screening-based global cognition | 13 | 8 |
| Brain–cognition | Memory | 13 | 7 |
| Brain–cognition | Processing speed | 13 | 6 |
| Brain–cognition | Executive function | 13 | 0 |
| Brain–cognition | Language | 13 | 0 |
| Risk–cognition | All cognitive outcomes | 21 | 9 |

Benjamini–Hochberg q values use the original complete families, with affected values recalculated after WMH exclusion. Risk–MRI: 160 tests in 5 outcome-type families; brain–cognition: 65 tests in 5 cognitive-outcome families of 13; risk–cognition (reported in this Supplement as context): 21 tests in 1 family. The 39 emphasised brain–cognition tests comprise screening-based global cognition, memory, and processing speed. Twenty risk–MRI and 3 risk–cognition depression tests remain in the computational correction but are excluded from substantive interpretation; 7 of the 10 significant risk–cognition rows are therefore interpreted. No alternative scientific-question regrouping or global brain–cognition q column is displayed. Prospective registration is not inferred from the use of this primary framework.

#### eTable 14. Complete Primary Brain–Cognition Association Results

| **Brain measure** | **Cognitive outcome** | **N** | **Cohorts, No.** | **β** | **95% CI** | ***I²*, %** | ***P* value** | ***q* value** |
| --- | --- | --- | --- | --- | --- | --- | --- | --- |
| Hippocampal volume | Screening-based global cognition | 4401 | 11 | 0.112 | 0.051 to 0.173 | 61.7 | <0.001 | 0.001 |
| Hippocampal volume | Memory | 4001 | 11 | 0.098 | 0.019 to 0.177 | 74.6 | 0.02 | 0.040 |
| Hippocampal volume | Processing speed | 4495 | 10 | 0.119 | 0.051 to 0.186 | 69.6 | <0.001 | 0.002 |
| Hippocampal volume | Executive function | 3856 | 10 | 0.030 | −0.049 to 0.110 | 72.6 | 0.46 | 0.847 |
| Hippocampal volume | Language | 3417 | 10 | 0.073 | −0.018 to 0.163 | 75.2 | 0.12 | 0.166 |
| Total grey matter | Screening-based global cognition | 4535 | 12 | 0.153 | 0.072 to 0.234 | 56.8 | <0.001 | 0.001 |
| Total grey matter | Memory | 3989 | 11 | 0.089 | 0.015 to 0.162 | 41.6 | 0.02 | 0.040 |
| Total grey matter | Processing speed | 4483 | 10 | 0.174 | 0.032 to 0.317 | 86.2 | 0.02 | 0.037 |
| Total grey matter | Executive function | 3844 | 10 | 0.105 | −0.031 to 0.242 | 79.0 | 0.13 | 0.357 |
| Total grey matter | Language | 3405 | 10 | 0.076 | −0.012 to 0.163 | 44.4 | 0.09 | 0.166 |
| Subcortical grey matter | Screening-based global cognition | 3538 | 10 | 0.101 | 0.056 to 0.146 | 0.6 | <0.001 | <0.001 |
| Subcortical grey matter | Memory | 3138 | 10 | 0.065 | 0.008 to 0.122 | 19.4 | 0.03 | 0.048 |
| Subcortical grey matter | Processing speed | 3635 | 9 | 0.105 | 0.019 to 0.190 | 65.4 | 0.02 | 0.037 |
| Subcortical grey matter | Executive function | 2993 | 9 | 0.009 | −0.074 to 0.092 | 52.1 | 0.84 | 0.886 |
| Subcortical grey matter | Language | 2554 | 9 | 0.090 | 0.013 to 0.167 | 37.3 | 0.02 | 0.082 |
| Cortical thickness | Screening-based global cognition | 3533 | 10 | 0.024 | −0.022 to 0.070 | 36.4 | 0.31 | 0.363 |
| Cortical thickness | Memory | 3133 | 10 | 0.011 | −0.030 to 0.052 | 18.2 | 0.60 | 0.651 |
| Cortical thickness | Processing speed | 3630 | 9 | 0.026 | −0.017 to 0.068 | 27.8 | 0.24 | 0.306 |
| Cortical thickness | Executive function | 2988 | 9 | 0.003 | −0.035 to 0.041 | 2.8 | 0.89 | 0.886 |
| Cortical thickness | Language | 2549 | 9 | 0.040 | −0.009 to 0.090 | 25.0 | 0.11 | 0.166 |
| Accumbens volume | Screening-based global cognition | 3538 | 10 | 0.093 | 0.035 to 0.152 | 57.8 | 0.002 | 0.004 |
| Accumbens volume | Memory | 3138 | 10 | 0.062 | 0.022 to 0.103 | 9.3 | 0.003 | 0.016 |
| Accumbens volume | Processing speed | 3635 | 9 | 0.080 | 0.016 to 0.144 | 65.2 | 0.01 | 0.037 |
| Accumbens volume | Executive function | 2993 | 9 | 0.040 | −0.016 to 0.097 | 45.4 | 0.16 | 0.357 |
| Accumbens volume | Language | 2554 | 9 | 0.039 | −0.005 to 0.083 | 4.2 | 0.08 | 0.166 |
| Putamen volume | Screening-based global cognition | 3538 | 10 | 0.063 | 0.026 to 0.100 | 0.0 | <0.001 | 0.002 |
| Putamen volume | Memory | 3138 | 10 | 0.030 | −0.020 to 0.080 | 28.9 | 0.24 | 0.348 |
| Putamen volume | Processing speed | 3635 | 9 | 0.030 | −0.039 to 0.099 | 65.2 | 0.39 | 0.463 |
| Putamen volume | Executive function | 2993 | 9 | 0.011 | −0.032 to 0.054 | 0.6 | 0.61 | 0.886 |
| Putamen volume | Language | 2554 | 9 | 0.051 | 0.006 to 0.097 | 0.0 | 0.03 | 0.082 |
| Amygdala volume | Screening-based global cognition | 3538 | 10 | 0.060 | −0.005 to 0.125 | 60.2 | 0.07 | 0.105 |
| Amygdala volume | Memory | 3138 | 10 | 0.034 | −0.006 to 0.074 | 0.0 | 0.10 | 0.159 |
| Amygdala volume | Processing speed | 3635 | 9 | 0.047 | −0.012 to 0.105 | 52.1 | 0.12 | 0.216 |
| Amygdala volume | Executive function | 2993 | 9 | −0.005 | −0.057 to 0.047 | 28.5 | 0.85 | 0.886 |
| Amygdala volume | Language | 2554 | 9 | 0.016 | −0.050 to 0.082 | 40.8 | 0.63 | 0.635 |
| Thalamic volume | Screening-based global cognition | 3538 | 10 | 0.075 | 0.034 to 0.117 | 0.0 | <0.001 | 0.001 |
| Thalamic volume | Memory | 3138 | 10 | 0.071 | 0.025 to 0.117 | 0.0 | 0.002 | 0.016 |
| Thalamic volume | Processing speed | 3635 | 9 | 0.140 | 0.068 to 0.212 | 58.1 | <0.001 | <0.001 |
| Thalamic volume | Executive function | 2993 | 9 | 0.066 | −0.016 to 0.148 | 58.8 | 0.12 | 0.357 |
| Thalamic volume | Language | 2554 | 9 | 0.090 | 0.003 to 0.177 | 56.6 | 0.04 | 0.110 |
| Whole-brain WMH | Screening-based global cognition | 3920 | 9 | −0.089 | −0.153 to −0.024 | 67.7 | 0.007 | 0.013 |
| Whole-brain WMH | Memory | 3410 | 8 | −0.048 | −0.084 to −0.012 | 0.0 | 0.009 | 0.038 |
| Whole-brain WMH | Processing speed | 4207 | 9 | −0.080 | −0.114 to −0.045 | 10.9 | <0.001 | <0.001 |
| Whole-brain WMH | Executive function | 3350 | 8 | −0.077 | −0.134 to −0.019 | 53.4 | 0.009 | 0.116 |
| Whole-brain WMH | Language | 2825 | 7 | −0.062 | −0.115 to −0.009 | 34.2 | 0.02 | 0.082 |
| Basal ganglia PVS | Screening-based global cognition | 2981 | 7 | −0.018 | −0.045 to 0.010 | 16.6 | 0.20 | 0.260 |
| Basal ganglia PVS | Memory | 2612 | 7 | 0.016 | −0.013 to 0.045 | 8.6 | 0.27 | 0.354 |
| Basal ganglia PVS | Processing speed | 3417 | 8 | −0.017 | −0.040 to 0.007 | 3.6 | 0.16 | 0.264 |
| Basal ganglia PVS | Executive function | 2546 | 7 | 0.023 | −0.004 to 0.051 | 0.0 | 0.09 | 0.357 |
| Basal ganglia PVS | Language | 2025 | 6 | 0.016 | −0.015 to 0.046 | 0.0 | 0.32 | 0.381 |
| Centrum semiovale PVS | Screening-based global cognition | 2981 | 7 | 0.012 | −0.034 to 0.057 | 43.2 | 0.62 | 0.667 |
| Centrum semiovale PVS | Memory | 2612 | 7 | 0.005 | −0.030 to 0.040 | 0.1 | 0.79 | 0.793 |
| Centrum semiovale PVS | Processing speed | 3417 | 8 | 0.018 | −0.011 to 0.048 | 0.0 | 0.22 | 0.306 |
| Centrum semiovale PVS | Executive function | 2546 | 7 | 0.006 | −0.030 to 0.041 | 0.0 | 0.76 | 0.886 |
| Centrum semiovale PVS | Language | 2025 | 6 | 0.019 | −0.035 to 0.073 | 36.2 | 0.49 | 0.533 |
| Total PVS | Screening-based global cognition | 2981 | 7 | −0.005 | −0.030 to 0.021 | 43.3 | 0.73 | 0.730 |
| Total PVS | Memory | 2612 | 7 | 0.011 | −0.011 to 0.032 | 12.9 | 0.33 | 0.390 |
| Total PVS | Processing speed | 3417 | 8 | −0.003 | −0.020 to 0.014 | 0.0 | 0.70 | 0.724 |
| Total PVS | Executive function | 2546 | 7 | 0.015 | −0.006 to 0.035 | 4.9 | 0.16 | 0.357 |
| Total PVS | Language | 2025 | 6 | 0.013 | −0.009 to 0.036 | 0.0 | 0.24 | 0.307 |
| Lacune count | Screening-based global cognition | 3867 | 8 | −0.114 | −0.211 to −0.017 | 42.1 | 0.02 | 0.035 |
| Lacune count | Memory | 3469 | 8 | −0.095 | −0.173 to −0.016 | 9.8 | 0.02 | 0.040 |
| Lacune count | Processing speed | 4299 | 9 | −0.026 | −0.170 to 0.118 | 69.5 | 0.72 | 0.724 |
| Lacune count | Executive function | 3404 | 8 | 0.040 | −0.137 to 0.217 | 73.7 | 0.66 | 0.886 |
| Lacune count | Language | 2880 | 7 | −0.111 | −0.208 to −0.014 | 25.3 | 0.03 | 0.082 |

All 65 implemented comparisons are shown. Benjamini–Hochberg correction is applied separately within each of 5 cognitive-outcome families, with 13 MRI predictors per family. Twenty-one comparisons meet *q* < 0.05, all within the 39 emphasised comparisons involving screening-based global cognition, memory, and processing speed. The association outcome labelled global cognition in earlier tables is screening-based; it is not the three-domain composite used for group profiles. Models adjust for age, sex, and education, with eTIV for WMH and volume predictors. Only the original per-outcome *q* values are shown. Results depend on cognitive and education harmonisation; the existing SLAS education-mapping sensitivity remains relevant.

#### eTable 15. Three-Group Omnibus Tests (White, East Asian, South Asian)

| **Outcome** | **Domain** | **Statistic** | **df1** | ***P* value** | **FDR q** |
| --- | --- | --- | --- | --- | --- |
| Total grey matter | Brain structure | 75.307 | 2 | <0.001 | <0.001 |
| Subcortical grey matter | Brain structure | 33.125 | 2 | <0.001 | <0.001 |
| Cortical thickness | Brain structure | 2.237 | 2 | 0.11 | 0.129 |
| Cerebral white matter | Brain structure | 15.562 | 2 | <0.001 | <0.001 |
| Brain parenchymal fraction | Brain structure | 23.159 | 2 | <0.001 | <0.001 |
| Hippocampal volume | Brain structure | 26.228 | 2 | <0.001 | <0.001 |
| Accumbens volume | Brain structure | 5.050 | 2 | 0.006 | 0.009 |
| Putamen volume | Brain structure | 17.197 | 2 | <0.001 | <0.001 |
| Amygdala volume | Brain structure | 18.225 | 2 | <0.001 | <0.001 |
| Thalamic volume | Brain structure | 36.476 | 2 | <0.001 | <0.001 |
| Whole-brain WMH | WMH | 8.597 | 2 | <0.001 | <0.001 |
| Periventricular WMH | WMH | 3.521 | 2 | 0.03 | 0.038 |
| Deep WMH | WMH | 0.531 | 2 | 0.59 | 0.588 |
| Processing speed | Cognition | 15.224 | 2 | <0.001 | <0.001 |
| Memory | Cognition | 1.564 | 2 | 0.21 | 0.229 |
| Executive function | Cognition | 12.575 | 2 | <0.001 | <0.001 |
| Language | Cognition | 2.300 | 1 | 0.13 | 0.149 |
| Global cognition (3-domain composite) | Cognition | 10.829 | 2 | <0.001 | <0.001 |
| Diabetes | Risk factor | 57.612 | 2 | <0.001 | <0.001 |
| Hypertension | Risk factor | 0.873 | 2 | 0.42 | 0.437 |
| High cholesterol | Risk factor | 24.782 | 2 | <0.001 | <0.001 |
| BMI | Risk factor | 14.983 | 2 | <0.001 | <0.001 |
| Education, years | Risk factor | 12.604 | 2 | <0.001 | <0.001 |
| Basal-ganglia PVS count | CSVD (separate family) | 2.160 | 2 | 0.34 | 0.672 |
| Centrum-semiovale PVS count | CSVD (separate family) | 6.378 | 2 | 0.04 | 0.288 |
| Total PVS count | CSVD (separate family) | 0.207 | 2 | 0.90 | 0.902 |
| Lacune count | CSVD (separate family) | 0.576 | 2 | 0.75 | 0.902 |
| Any basal-ganglia PVS | CSVD (separate family) | 0.215 | 2 | 0.81 | 0.902 |
| Any centrum-semiovale PVS | CSVD (separate family) | 2.324 | 2 | 0.10 | 0.343 |
| Any lacune | CSVD (separate family) | 0.958 | 2 | 0.38 | 0.672 |

Omnibus tests are F tests of the ethnoracial group term in the additive profile models of eTable 16 (group, cohort, age, and sex), comparing White, East Asian, and South Asian participants; language has 1 df because only one group contrast was estimable. FDR q values for these 23 outcomes are Benjamini–Hochberg corrected across the 23 tests. CSVD rows test the cohort-adjusted PVS and lacune levels of eTable 16 (likelihood-ratio χ² from negative-binomial models for counts; F from linear-probability models for presence) and are corrected as a separate family of 7 tests, outside the 23-test family. Omnibus tests of the count models without a cohort term are in eTable 33.

#### eTable 16. Adjusted Ethnoracial Group Profiles

**A. Vascular risk factors**

Adjusted prevalence or mean (95% CI), in the units shown.

| **Measure** | **Blackᵃ** | **East Asian** | **South Asian** | **Southeast Asianᵃ** | **White** |
| --- | --- | --- | --- | --- | --- |
| Diabetes, % | 29.5 (23.1 to 35.8) k = 1 | 16.1 (13.1 to 19.1) k = 8 | 39.5 (35.6 to 43.5) k = 4 | 24.1 (18.8 to 29.5) k = 2 | 17.4 (12.7 to 22.2) k = 5 |
| Hypertension, % | 68.2 (60.0 to 76.4) k = 1 | 62.4 (58.5 to 66.3) k = 8 | 60.9 (55.8 to 65.9) k = 4 | 70.1 (63.2 to 77.0) k = 2 | 55.9 (49.8 to 62.0) k = 5 |
| High cholesterol, % | 38.5 (30.6 to 46.3) k = 1 | 38.9 (34.9 to 43.0) k = 7 | 58.4 (53.5 to 63.3) k = 4 | 53.3 (46.6 to 60.0) k = 2 | 52.4 (46.8 to 58.1) k = 5 |
| Body mass index, kg/m² | 28.67 (27.94 to 29.40) k = 1 | 24.10 (23.59 to 24.61) k = 5 | 26.13 (25.49 to 26.77) k = 3 | 27.13 (24.75 to 29.51) k = 1 | 26.43 (25.94 to 26.92) k = 5 |

Profiles use ethnoracial group, cohort, age, and sex, with equal cohort weights. Binary-condition prevalences are from linear-probability models; values are percentages, not odds ratios. BMI is continuous. These are standardised cohort-mixture profiles, not population prevalence estimates. Additional vascular measures remain reported in their original descriptive and association tables, not substituted as adjusted means.

ᵃ Black and Southeast Asian profiles are descriptive because comparative support is limited. Confidence intervals describe each adjusted level; separate model contrasts are required to test group differences. k denotes contributing cohorts, not independent within-cohort comparisons.

**eTable 16. Adjusted Ethnoracial Group Profiles (continued)**

**B. Structural brain MRI**

Adjusted mean (95% CI), within-cohort SD units.

| **Measure** | **Blackᵃ** | **East Asian** | **South Asian** | **Southeast Asianᵃ** | **White** |
| --- | --- | --- | --- | --- | --- |
| Total grey matter | −0.316 (−0.467 to −0.165) k = 1 | −0.094 (−0.170 to −0.018) k = 9 | −0.551 (−0.648 to −0.453) k = 4 | −0.369 (−0.501 to −0.237) k = 2 | 0.377 (0.262 to 0.491) k = 5 |
| Subcortical grey matter | −0.019 (−0.178 to 0.141) k = 1 | −0.029 (−0.133 to 0.074) k = 7 | −0.531 (−0.671 to −0.392) k = 3 | −0.538 (−1.023 to −0.053) k = 1 | 0.184 (0.070 to 0.299) k = 5 |
| Cortical thickness | −0.165 (−0.340 to 0.010) k = 1 | −0.159 (−0.272 to −0.046) k = 7 | 0.029 (−0.125 to 0.182) k = 3 | −0.054 (−0.587 to 0.479) k = 1 | 0.053 (−0.073 to 0.179) k = 5 |
| Cerebral white matter volume | 0.287 (0.129 to 0.445) k = 1 | 0.106 (0.027 to 0.185) k = 9 | −0.227 (−0.328 to −0.125) k = 4 | 0.103 (−0.035 to 0.241) k = 2 | −0.120 (−0.239 to 0.000) k = 5 |
| Brain parenchymal fraction | 0.097 (−0.070 to 0.264) k = 1 | 0.039 (−0.045 to 0.123) k = 9 | 0.221 (0.114 to 0.329) k = 4 | −0.020 (−0.166 to 0.127) k = 2 | −0.360 (−0.487 to −0.234) k = 5 |
| Hippocampal volume | −0.184 (−0.344 to −0.023) k = 1 | −0.008 (−0.095 to 0.079) k = 8 | −0.380 (−0.485 to −0.276) k = 4 | −0.290 (−0.431 to −0.149) k = 2 | 0.089 (−0.028 to 0.207) k = 5 |
| Thalamic volume | 0.231 (0.068 to 0.393) k = 1 | −0.122 (−0.227 to −0.016) k = 7 | −0.534 (−0.677 to −0.392) k = 3 | −0.723 (−1.218 to −0.229) k = 1 | 0.261 (0.144 to 0.378) k = 5 |
| Putamen volume | −0.380 (−0.548 to −0.213) k = 1 | 0.076 (−0.033 to 0.185) k = 7 | −0.416 (−0.563 to −0.269) k = 3 | −0.348 (−0.860 to 0.163) k = 1 | 0.057 (−0.064 to 0.177) k = 5 |
| Amygdala volume | −0.136 (−0.303 to 0.031) k = 1 | −0.261 (−0.370 to −0.153) k = 7 | −0.122 (−0.269 to 0.025) k = 3 | −0.485 (−0.995 to 0.025) k = 1 | 0.326 (0.206 to 0.447) k = 5 |
| Accumbens volume | −0.287 (−0.459 to −0.115) k = 1 | −0.097 (−0.208 to 0.015) k = 7 | −0.217 (−0.368 to −0.066) k = 3 | −0.121 (−0.646 to 0.404) k = 1 | 0.098 (−0.026 to 0.222) k = 5 |

Models include ethnoracial group, cohort, age, and sex, with equal cohort weights, without estimated total intracranial volume (eTIV). Means are standardised profiles, not native volumes, thicknesses, or population reference values. Head-size-adjusted contrasts are reported separately in the sensitivity analyses (eTables 21 and 22).

ᵃ Black and Southeast Asian profiles are descriptive because comparative support is limited. Confidence intervals describe each adjusted level; separate model contrasts are required to test group differences. k denotes contributing cohorts, not independent within-cohort comparisons.

**eTable 16. Adjusted Ethnoracial Group Profiles (continued)**

**C. Cerebral small vessel disease markers**

Adjusted WMH means, counts, and presence (95% CI).

**WMH: within-cohort SD units**

| **Measure** | **Blackᵃ** | **East Asian** | **South Asian** | **Southeast Asianᵃ** | **White** |
| --- | --- | --- | --- | --- | --- |
| Whole-brain WMH | 0.171 (0.004 to 0.337) k = 1 | −0.002 (−0.086 to 0.083) k = 7 | −0.231 (−0.343 to −0.119) k = 3 | 0.126 (−0.020 to 0.272) k = 2 | 0.050 (−0.070 to 0.171) k = 4 |
| Periventricular WMH | 0.141 (−0.030 to 0.311) k = 1 | −0.097 (−0.213 to 0.018) k = 5 | −0.220 (−0.380 to −0.060) k = 2 | −0.132 (−0.661 to 0.397) k = 1 | 0.045 (−0.066 to 0.156) k = 4 |
| Deep WMH | 0.168 (−0.006 to 0.342) k = 1 | −0.041 (−0.158 to 0.077) k = 5 | −0.106 (−0.270 to 0.057) k = 2 | 0.244 (−0.295 to 0.783) k = 1 | −0.004 (−0.117 to 0.108) k = 4 |

**Counts without a cohort term (the model of eTable 19): adjusted expected number per participant**

| **Measure** | **Blackᵃ** | **East Asian** | **South Asian** | **Southeast Asianᵃ** | **White** |
| --- | --- | --- | --- | --- | --- |
| Basal-ganglia PVS | 1.2887 (1.0541 to 1.5756) | 1.2243 (1.1404 to 1.3143) | 0.9495 (0.7756 to 1.1623) | 1.1654 (0.5962 to 2.2782) | 1.2135 (1.1407 to 1.2911) |
| Centrum-semiovale PVS | 0.6308 (0.4472 to 0.8897) | 0.4556 (0.4006 to 0.5183) | 0.4753 (0.3394 to 0.6656) | 0.2521 (0.0611 to 1.0393) | 0.4766 (0.4264 to 0.5326) |
| Total PVS | 1.9228 (1.6008 to 2.3095) | 1.6821 (1.5744 to 1.7973) | 1.4333 (1.1953 to 1.7186) | 1.4299 (0.7499 to 2.7264) | 1.6891 (1.5945 to 1.7893) |
| Lacune count | 0.1002 (0.0520 to 0.1931) | 0.0993 (0.0822 to 0.1198) | 0.1296 (0.0937 to 0.1792) | 0.2637 (0.1914 to 0.3633) | 0.1146 (0.0957 to 0.1372) |

**Counts and presence with cohort adjustment (the specification of the other profiles): expected number per participant or percent**

| **Measure** | **Blackᵃ** | **East Asian** | **South Asian** | **Southeast Asianᵃ** | **White** | **Omnibus q** |
| --- | --- | --- | --- | --- | --- | --- |
| Basal-ganglia PVS count | 1.339 (1.058 to 1.695) k = 1 | 1.242 (1.055 to 1.461) k = 4 | 0.997 (0.791 to 1.257) k = 2 | 1.218 (0.606 to 2.449) k = 1 | 1.112 (0.951 to 1.301) k = 4 | 0.672 |
| Centrum-semiovale PVS count | 0.969 (0.637 to 1.474) k = 1 | 0.403 (0.292 to 0.555) k = 4 | 0.722 (0.483 to 1.079) k = 2 | 0.299 (0.070 to 1.269) k = 1 | 0.440 (0.325 to 0.596) k = 4 | 0.288 |
| Total PVS count | 2.188 (1.763 to 2.717) k = 1 | 1.662 (1.426 to 1.937) k = 4 | 1.636 (1.326 to 2.018) k = 2 | 1.539 (0.788 to 3.005) k = 1 | 1.547 (1.336 to 1.791) k = 4 | 0.902 |
| Lacune count | 0.131 (0.062 to 0.280) k = 1 | 0.103 (0.066 to 0.159) k = 5 | 0.096 (0.059 to 0.156) k = 3 | 0.163 (0.095 to 0.278) k = 2 | 0.070 (0.040 to 0.123) k = 4 | 0.902 |
| Any basal-ganglia PVS, % | 53.2 (44.6 to 61.9) k = 1 | 54.2 (48.3 to 60.0) k = 4 | 50.9 (42.9 to 59.0) k = 2 | 57.9 (31.1 to 84.7) k = 1 | 50.6 (45.0 to 56.2) k = 4 | 0.902 |
| Any centrum-semiovale PVS, % | 34.0 (26.5 to 41.6) k = 1 | 22.3 (17.2 to 27.4) k = 4 | 31.2 (24.1 to 38.3) k = 2 | 11.7 (0.0 to 35.1) k = 1 | 24.4 (19.5 to 29.3) k = 4 | 0.343 |
| Any lacune, % | 9.4 (4.5 to 14.3) k = 1 | 9.6 (6.8 to 12.4) k = 5 | 7.2 (3.9 to 10.6) k = 3 | 14.0 (9.6 to 18.4) k = 2 | 6.4 (3.1 to 9.7) k = 4 | 0.672 |

WMH profiles use cohort-, age-, and sex-adjusted linear models with equal cohort weights; primary profiles omit eTIV. Counts without a cohort term are expected counts per participant from negative-binomial models including ethnoracial group, age, sex, and education, without cohort or an offset (the model of eTable 19); they are descriptive, not cohort-adjusted comparisons. Counts and presence with cohort adjustment use the specification of the other profiles (ethnoracial group, cohort, age, and sex, with equal cohort weights): negative-binomial models for counts and linear-probability models for presence (count of 1 or more), with lower confidence limits below 0 shown as 0. Their three-group omnibus tests (White, East Asian, South Asian; Omnibus q column) form a separate FDR family of 7 outcomes (eTable 15); the Black and Southeast Asian estimates are descriptive. Southeast Asian PVS estimates rest on 14 SLAS participants, Southeast Asian lacune estimates on EDIS and SLAS participants, and Black estimates on UK Biobank. WMH indicates white matter hyperintensities; PVS, perivascular spaces. Lacune estimates use the combined rater counts and the EDIS cohort ratings, which can sum positive raters’ counts without lesion-level deduplication; they are not verified unique-lesion means.

ᵃ Black and Southeast Asian profiles are descriptive because comparative support is limited. Confidence intervals describe each adjusted level; separate model contrasts are required to test group differences. k denotes contributing cohorts, not independent within-cohort comparisons.

**eTable 16. Adjusted Ethnoracial Group Profiles (continued)**

**D. Cognition**

Adjusted mean (95% CI), standardised cognitive-score units.

| **Measure** | **Blackᵃ** | **East Asian** | **South Asian** | **Southeast Asianᵃ** | **White** |
| --- | --- | --- | --- | --- | --- |
| Global cognition (3-domain composite) | −0.300 (−0.534 to −0.065) k = 1 | 0.089 (−0.051 to 0.229) k = 5 | 0.026 (−0.131 to 0.183) k = 3 | −0.715 (−0.907 to −0.524) k = 1 | 0.611 (0.475 to 0.746) k = 5 |
| Memory | −0.162 (−0.374 to 0.050) k = 1 | 0.044 (−0.068 to 0.156) k = 7 | 0.095 (−0.032 to 0.222) k = 4 | −0.461 (−0.627 to −0.295) k = 1 | 0.258 (0.117 to 0.398) k = 5 |
| Processing speed | −0.273 (−0.504 to −0.041) k = 1 | 0.046 (−0.080 to 0.172) k = 7 | −0.160 (−0.310 to −0.010) k = 3 | −0.724 (−0.910 to −0.538) k = 1 | 0.517 (0.372 to 0.662) k = 5 |
| Executive function | −0.332 (−0.563 to −0.101) k = 1 | −0.023 (−0.147 to 0.100) k = 7 | −0.013 (−0.161 to 0.135) k = 3 | −0.559 (−0.742 to −0.377) k = 1 | 0.583 (0.440 to 0.725) k = 5 |
| Language | Not available | Not available | Not available | Not available | Not available |

The global score is the three-domain composite, not the screening-based global score used in primary two-stage association models. Profiles include ethnoracial group, cohort, age, and sex; the cognitive scores contain upstream harmonisation and demographic adjustment. These are contextual profiles, not ethnoracial cognitive norms. Absolute adjusted language means are not available: the source flags four group estimates as nonestimable and contains no Black-group estimate. Available language contrasts are included in eTable 18.

ᵃ Black and Southeast Asian profiles are descriptive because comparative support is limited. Confidence intervals describe each adjusted level; separate model contrasts are required to test group differences. k denotes contributing cohorts, not independent within-cohort comparisons.

**eTable 16. Adjusted Ethnoracial Group Profiles (continued)**

**E. Socioeconomic measures**

Adjusted mean (95% CI), where available.

| **Measure** | **Blackᵃ** | **East Asian** | **South Asian** | **Southeast Asianᵃ** | **White** |
| --- | --- | --- | --- | --- | --- |
| Education, y | 10.87 (10.18 to 11.56) k = 1 | 10.54 (10.21 to 10.86) k = 9 | 11.73 (11.31 to 12.16) k = 4 | 9.13 (8.55 to 9.71) k = 2 | 10.53 (10.01 to 11.04) k = 5 |
| Household income or financial position | Not available | Not available | Not available | Not available | Not available |
| Occupation or occupational position | Not available | Not available | Not available | Not available | Not available |
| Area-level deprivation | Not available | Not available | Not available | Not available | Not available |

Education is expressed in years or qualification-derived years-equivalent. The complete-case linear model includes group, cohort, age, and sex; estimated marginal means use equal cohort and sex weights with age at the estimation-sample mean. Education is one socioeconomic indicator, not a composite SES score. No group-profile models were fitted for income, occupation, or deprivation. Available occupation measures have different codings and are held by single-group cohorts; income and deprivation would require separate, cohort-specific modelling. Their observed distributions (eTable 29) and within-cohort adjustment analyses (eTables 27 and 28) are not substituted for adjusted group means. SES denotes socioeconomic status.

ᵃ Black and Southeast Asian profiles are descriptive because comparative support is limited. Confidence intervals describe each adjusted level; separate model contrasts are required to test group differences. k denotes contributing cohorts, not independent within-cohort comparisons.

#### eTable 17. Model Specifications for Adjusted Ethnoracial Group Profiles

| **Section** | **Measure** | **Model and adjustment** | **Reported scale** | **Interpretation** |
| --- | --- | --- | --- | --- |
| Vascular risk (eTable 16A) | Diabetes, hypertension, high cholesterol | Additive linear-probability model: ethnoracial group + cohort + age + sex | Percent (95% CI); equal cohort weights | Adjusted levels; use the corresponding contrast for statistical comparisons. |
| Vascular risk (eTable 16A) | Body mass index | Additive linear model: group + cohort + age + sex | kg/m² (95% CI); equal cohort weights | Not obesity prevalence or a threshold-based outcome. |
| Structural MRI (eTable 16B) | Volumes, cortical thickness, brain parenchymal fraction | Additive linear model: group + cohort + age + sex; no eTIV in primary profiles | Within-cohort SD units (95% CI); equal cohort weights | Head-size sensitivity contrasts use a different specification. |
| CSVD (eTable 16C) | Whole-brain, periventricular, and deep WMH | Additive linear model: group + cohort + age + sex; harmonised WMH with log10(native volume + 1) fallback, standardised within cohort | Within-cohort SD units (95% CI); equal cohort weights | Group-profile transformations and pooling differ from some association analyses. |
| CSVD (eTable 16C) | PVS and lacune counts without a cohort term | Negative-binomial model, log link: group + age + sex + education; no cohort or offset | Expected count per participant (95% CI) | Descriptive; not a cohort-adjusted group comparison. |
| CSVD (eTable 16C) | PVS and lacune counts and presence with cohort adjustment | Negative-binomial (counts) or linear-probability (presence) model, log or identity link: group + cohort + age + sex | Expected count per participant or percent (95% CI); equal cohort weights | Adjusted levels on the profile specification; omnibus tests in a separate FDR family of 7 outcomes. |
| Cognition (eTable 16D) | Three-domain global composite and separate cognitive scores | Additive linear model: group + cohort + age + sex; source scores contain demographic adjustment | Standardised score units (95% CI); equal cohort weights | Contextual profiles, not population norms; screening-based global cognition is distinct. |
| Socioeconomic measures (eTable 16E) | Education | Additive linear model: group + cohort + age + sex | Years or years-equivalent (95% CI); equal cohort and sex weights; age at estimation-sample mean | Education is not an overall SES score. |
| Socioeconomic measures (eTable 16E) | Income, occupation, area-level deprivation | Adjusted group estimates not available; source-specific distributions and sensitivity models retained | Cohort-specific categories or scales | Do not pool raw currency bands or treat adjustment coefficients as marginal means. |

No primary model or correction family was refitted for this display. k in eTable 16 describes observed cohort contributions to each group and measure. Missing estimates are not zeros. eMethods 3–6 describe measurement, transformations, analysis populations, and sensitivity analyses. Abbreviations: CSVD, cerebral small vessel disease; PVS, perivascular spaces; eTIV, estimated total intracranial volume; SES, socioeconomic status; WMH, white matter hyperintensities.

#### eTable 18. All Pairwise Ethnoracial Group Contrasts (10 Pairs × 23 Outcomes) With Identification Class and the Expanded-Family FDR q

| **Outcome** | **Contrast** | **Estimate** | **SE** | ***P* value** | **FDR q** |
| --- | --- | --- | --- | --- | --- |
| Diabetes | White − East Asian [B: UK Biobank] | 0.0129 | 0.0370 | 0.73 | 0.804 |
| Diabetes | White − South Asian [B: UK Biobank] | −0.2213 | 0.0358 | <0.001 | <0.001 |
| Diabetes | White − Southeast Asian [P] | −0.0672 | 0.0422 | 0.11 | 0.177 |
| Diabetes | White − Black [B: UK Biobank] | −0.1204 | 0.0387 | 0.002 | 0.005 |
| Diabetes | East Asian − South Asian [B: EDIS; SLAS; UK Biobank] | −0.2342 | 0.0232 | <0.001 | <0.001 |
| Diabetes | East Asian − Southeast Asian [B: EDIS; SLAS] | −0.0801 | 0.0271 | 0.003 | 0.008 |
| Diabetes | East Asian − Black [B: UK Biobank] | −0.1333 | 0.0369 | <0.001 | <0.001 |
| Diabetes | South Asian − Southeast Asian [B: EDIS; SLAS] | 0.1541 | 0.0270 | <0.001 | <0.001 |
| Diabetes | South Asian − Black [B: UK Biobank] | 0.1009 | 0.0357 | 0.005 | 0.011 |
| Diabetes | Southeast Asian − Black [P] | −0.0532 | 0.0422 | 0.21 | 0.299 |
| Hypertension | White − East Asian [B: UK Biobank] | −0.0650 | 0.0478 | 0.17 | 0.261 |
| Hypertension | White − South Asian [B: UK Biobank] | −0.0496 | 0.0462 | 0.28 | 0.383 |
| Hypertension | White − Southeast Asian [P] | −0.1418 | 0.0546 | 0.009 | 0.020 |
| Hypertension | White − Black [B: UK Biobank] | −0.1231 | 0.0500 | 0.01 | 0.029 |
| Hypertension | East Asian − South Asian [B: EDIS; SLAS; UK Biobank] | 0.0154 | 0.0300 | 0.61 | 0.699 |
| Hypertension | East Asian − Southeast Asian [B: EDIS; SLAS] | −0.0768 | 0.0350 | 0.03 | 0.054 |
| Hypertension | East Asian − Black [B: UK Biobank] | −0.0581 | 0.0477 | 0.22 | 0.316 |
| Hypertension | South Asian − Southeast Asian [B: EDIS; SLAS] | −0.0922 | 0.0349 | 0.008 | 0.018 |
| Hypertension | South Asian − Black [B: UK Biobank] | −0.0735 | 0.0462 | 0.11 | 0.177 |
| Hypertension | Southeast Asian − Black [P] | 0.0187 | 0.0546 | 0.73 | 0.804 |
| High cholesterol | White − East Asian [B: UK Biobank] | 0.1350 | 0.0457 | 0.003 | 0.008 |
| High cholesterol | White − South Asian [B: UK Biobank] | −0.0597 | 0.0442 | 0.18 | 0.265 |
| High cholesterol | White − Southeast Asian [P] | −0.0088 | 0.0522 | 0.87 | 0.911 |
| High cholesterol | White − Black [B: UK Biobank] | 0.1397 | 0.0479 | 0.004 | 0.009 |
| High cholesterol | East Asian − South Asian [B: EDIS; SLAS; UK Biobank] | −0.1947 | 0.0287 | <0.001 | <0.001 |
| High cholesterol | East Asian − Southeast Asian [B: EDIS; SLAS] | −0.1438 | 0.0335 | <0.001 | <0.001 |
| High cholesterol | East Asian − Black [B: UK Biobank] | 0.0047 | 0.0457 | 0.92 | 0.940 |
| High cholesterol | South Asian − Southeast Asian [B: EDIS; SLAS] | 0.0509 | 0.0334 | 0.13 | 0.198 |
| High cholesterol | South Asian − Black [B: UK Biobank] | 0.1994 | 0.0442 | <0.001 | <0.001 |
| High cholesterol | Southeast Asian − Black [P] | 0.1485 | 0.0522 | 0.004 | 0.011 |
| BMI | White − East Asian [B: UK Biobank] | 2.3324 | 0.4681 | <0.001 | <0.001 |
| BMI | White − South Asian [B: UK Biobank] | 0.2979 | 0.4326 | 0.49 | 0.592 |
| BMI | White − Southeast Asian [P] | −0.7012 | 1.2786 | 0.58 | 0.681 |
| BMI | White − Black [B: UK Biobank] | −2.2399 | 0.4403 | <0.001 | <0.001 |
| BMI | East Asian − South Asian [B: SLAS; UK Biobank] | −2.0345 | 0.4395 | <0.001 | <0.001 |
| BMI | East Asian − Southeast Asian [B: SLAS] | −3.0336 | 1.1975 | 0.01 | 0.024 |
| BMI | East Asian − Black [B: UK Biobank] | −4.5723 | 0.4674 | <0.001 | <0.001 |
| BMI | South Asian − Southeast Asian [B: SLAS] | −0.9990 | 1.2631 | 0.43 | 0.531 |
| BMI | South Asian − Black [B: UK Biobank] | −2.5378 | 0.4328 | <0.001 | <0.001 |
| BMI | Southeast Asian − Black [P] | −1.5387 | 1.2784 | 0.23 | 0.317 |
| Education, years | White − East Asian [B: UK Biobank] | −0.0128 | 0.4011 | 0.97 | 0.979 |
| Education, years | White − South Asian [B: UK Biobank] | −1.2076 | 0.3881 | 0.002 | 0.005 |
| Education, years | White − Southeast Asian [P] | 1.3940 | 0.4585 | 0.002 | 0.006 |
| Education, years | White − Black [B: UK Biobank] | −0.3431 | 0.4201 | 0.41 | 0.519 |
| Education, years | East Asian − South Asian [B: EDIS; SLAS; UK Biobank] | −1.1948 | 0.2520 | <0.001 | <0.001 |
| Education, years | East Asian − Southeast Asian [B: EDIS; SLAS] | 1.4068 | 0.2940 | <0.001 | <0.001 |
| Education, years | East Asian − Black [B: UK Biobank] | −0.3303 | 0.4009 | 0.41 | 0.516 |
| Education, years | South Asian − Southeast Asian [B: EDIS; SLAS] | 2.6016 | 0.2938 | <0.001 | <0.001 |
| Education, years | South Asian − Black [B: UK Biobank] | 0.8645 | 0.3880 | 0.03 | 0.051 |
| Education, years | Southeast Asian − Black [P] | −1.7371 | 0.4585 | <0.001 | <0.001 |
| Whole-brain WMH | White − East Asian [B: UK Biobank] | 0.0518 | 0.0975 | 0.60 | 0.691 |
| Whole-brain WMH | White − South Asian [B: UK Biobank] | 0.2816 | 0.0942 | 0.003 | 0.007 |
| Whole-brain WMH | White − Southeast Asian [P] | −0.0758 | 0.1124 | 0.50 | 0.600 |
| Whole-brain WMH | White − Black [B: UK Biobank] | −0.1207 | 0.1019 | 0.24 | 0.323 |
| Whole-brain WMH | East Asian − South Asian [B: EDIS; SLAS; UK Biobank] | 0.2297 | 0.0629 | <0.001 | <0.001 |
| Whole-brain WMH | East Asian − Southeast Asian [B: EDIS; SLAS] | −0.1276 | 0.0729 | 0.08 | 0.132 |
| Whole-brain WMH | East Asian − Black [B: UK Biobank] | −0.1725 | 0.0974 | 0.08 | 0.127 |
| Whole-brain WMH | South Asian − Southeast Asian [B: EDIS; SLAS] | −0.3574 | 0.0745 | <0.001 | <0.001 |
| Whole-brain WMH | South Asian − Black [B: UK Biobank] | −0.4022 | 0.0941 | <0.001 | <0.001 |
| Whole-brain WMH | Southeast Asian − Black [P] | −0.0449 | 0.1125 | 0.69 | 0.785 |
| Periventricular WMH | White − East Asian [B: UK Biobank] | 0.1424 | 0.1086 | 0.19 | 0.279 |
| Periventricular WMH | White − South Asian [B: UK Biobank] | 0.2652 | 0.1001 | 0.008 | 0.018 |
| Periventricular WMH | White − Southeast Asian [P] | 0.1771 | 0.2864 | 0.54 | 0.636 |
| Periventricular WMH | White − Black [B: UK Biobank] | −0.0955 | 0.1023 | 0.35 | 0.454 |
| Periventricular WMH | East Asian − South Asian [B: SLAS; UK Biobank] | 0.1228 | 0.1016 | 0.23 | 0.317 |
| Periventricular WMH | East Asian − Southeast Asian [B: SLAS] | 0.0347 | 0.2670 | 0.90 | 0.930 |
| Periventricular WMH | East Asian − Black [B: UK Biobank] | −0.2379 | 0.1080 | 0.03 | 0.054 |
| Periventricular WMH | South Asian − Southeast Asian [B: SLAS] | −0.0880 | 0.2826 | 0.76 | 0.818 |
| Periventricular WMH | South Asian − Black [B: UK Biobank] | −0.3607 | 0.1002 | <0.001 | <0.001 |
| Periventricular WMH | Southeast Asian − Black [P] | −0.2726 | 0.2863 | 0.34 | 0.445 |
| Deep WMH | White − East Asian [B: UK Biobank] | 0.0363 | 0.1106 | 0.74 | 0.812 |
| Deep WMH | White − South Asian [B: UK Biobank] | 0.1023 | 0.1019 | 0.32 | 0.417 |
| Deep WMH | White − Southeast Asian [P] | −0.2481 | 0.2917 | 0.40 | 0.503 |
| Deep WMH | White − Black [B: UK Biobank] | −0.1724 | 0.1041 | 0.10 | 0.158 |
| Deep WMH | East Asian − South Asian [B: SLAS; UK Biobank] | 0.0659 | 0.1035 | 0.52 | 0.625 |
| Deep WMH | East Asian − Southeast Asian [B: SLAS] | −0.2844 | 0.2719 | 0.30 | 0.393 |
| Deep WMH | East Asian − Black [B: UK Biobank] | −0.2087 | 0.1100 | 0.06 | 0.100 |
| Deep WMH | South Asian − Southeast Asian [B: SLAS] | −0.3503 | 0.2878 | 0.22 | 0.316 |
| Deep WMH | South Asian − Black [B: UK Biobank] | −0.2746 | 0.1020 | 0.007 | 0.016 |
| Deep WMH | Southeast Asian − Black [P] | 0.0757 | 0.2915 | 0.80 | 0.852 |
| Total grey matter | White − East Asian [B: UK Biobank] | 0.4705 | 0.0868 | <0.001 | <0.001 |
| Total grey matter | White − South Asian [B: UK Biobank] | 0.9275 | 0.0839 | <0.001 | <0.001 |
| Total grey matter | White − Southeast Asian [P] | 0.7456 | 0.1006 | <0.001 | <0.001 |
| Total grey matter | White − Black [B: UK Biobank] | 0.6926 | 0.0907 | <0.001 | <0.001 |
| Total grey matter | East Asian − South Asian [B: EDIS; SLAS; UK Biobank] | 0.4571 | 0.0560 | <0.001 | <0.001 |
| Total grey matter | East Asian − Southeast Asian [B: EDIS; SLAS] | 0.2751 | 0.0657 | <0.001 | <0.001 |
| Total grey matter | East Asian − Black [B: UK Biobank] | 0.2221 | 0.0867 | 0.01 | 0.022 |
| Total grey matter | South Asian − Southeast Asian [B: EDIS; SLAS] | −0.1819 | 0.0671 | 0.007 | 0.015 |
| Total grey matter | South Asian − Black [B: UK Biobank] | −0.2349 | 0.0838 | 0.005 | 0.012 |
| Total grey matter | Southeast Asian − Black [P] | −0.0530 | 0.1006 | 0.60 | 0.691 |
| Subcortical grey matter | White − East Asian [B: UK Biobank] | 0.2134 | 0.0992 | 0.03 | 0.059 |
| Subcortical grey matter | White − South Asian [B: UK Biobank] | 0.7151 | 0.0916 | <0.001 | <0.001 |
| Subcortical grey matter | White − Southeast Asian [P] | 0.7220 | 0.2622 | 0.006 | 0.014 |
| Subcortical grey matter | White − Black [B: UK Biobank] | 0.2025 | 0.0935 | 0.03 | 0.058 |
| Subcortical grey matter | East Asian − South Asian [B: SLAS; UK Biobank] | 0.5018 | 0.0929 | <0.001 | <0.001 |
| Subcortical grey matter | East Asian − Southeast Asian [B: SLAS] | 0.5087 | 0.2445 | 0.04 | 0.068 |
| Subcortical grey matter | East Asian − Black [B: UK Biobank] | −0.0108 | 0.0988 | 0.91 | 0.938 |
| Subcortical grey matter | South Asian − Southeast Asian [B: SLAS] | 0.0069 | 0.2587 | 0.98 | 0.979 |
| Subcortical grey matter | South Asian − Black [B: UK Biobank] | −0.5126 | 0.0917 | <0.001 | <0.001 |
| Subcortical grey matter | Southeast Asian − Black [P] | −0.5195 | 0.2621 | 0.05 | 0.085 |
| Cortical thickness | White − East Asian [B: UK Biobank] | 0.2118 | 0.1089 | 0.05 | 0.092 |
| Cortical thickness | White − South Asian [B: UK Biobank] | 0.0241 | 0.1006 | 0.81 | 0.861 |
| Cortical thickness | White − Southeast Asian [P] | 0.1065 | 0.2879 | 0.71 | 0.794 |
| Cortical thickness | White − Black [B: UK Biobank] | 0.2179 | 0.1027 | 0.03 | 0.062 |
| Cortical thickness | East Asian − South Asian [B: SLAS; UK Biobank] | −0.1877 | 0.1020 | 0.07 | 0.113 |
| Cortical thickness | East Asian − Southeast Asian [B: SLAS] | −0.1053 | 0.2684 | 0.69 | 0.787 |
| Cortical thickness | East Asian − Black [B: UK Biobank] | 0.0061 | 0.1085 | 0.95 | 0.968 |
| Cortical thickness | South Asian − Southeast Asian [B: SLAS] | 0.0824 | 0.2840 | 0.77 | 0.832 |
| Cortical thickness | South Asian − Black [B: UK Biobank] | 0.1938 | 0.1007 | 0.05 | 0.095 |
| Cortical thickness | Southeast Asian − Black [P] | 0.1115 | 0.2878 | 0.70 | 0.787 |
| Cerebral white matter | White − East Asian [B: UK Biobank] | −0.2258 | 0.0907 | 0.01 | 0.027 |
| Cerebral white matter | White − South Asian [B: UK Biobank] | 0.1071 | 0.0876 | 0.22 | 0.316 |
| Cerebral white matter | White − Southeast Asian [P] | −0.2227 | 0.1050 | 0.03 | 0.062 |
| Cerebral white matter | White − Black [B: UK Biobank] | −0.4068 | 0.0947 | <0.001 | <0.001 |
| Cerebral white matter | East Asian − South Asian [B: EDIS; SLAS; UK Biobank] | 0.3329 | 0.0585 | <0.001 | <0.001 |
| Cerebral white matter | East Asian − Southeast Asian [B: EDIS; SLAS] | 0.0031 | 0.0686 | 0.96 | 0.973 |
| Cerebral white matter | East Asian − Black [B: UK Biobank] | −0.1810 | 0.0906 | 0.05 | 0.082 |
| Cerebral white matter | South Asian − Southeast Asian [B: EDIS; SLAS] | −0.3298 | 0.0700 | <0.001 | <0.001 |
| Cerebral white matter | South Asian − Black [B: UK Biobank] | −0.5139 | 0.0875 | <0.001 | <0.001 |
| Cerebral white matter | Southeast Asian − Black [P] | −0.1841 | 0.1051 | 0.08 | 0.132 |
| Brain parenchymal fraction | White − East Asian [B: UK Biobank] | −0.3990 | 0.0961 | <0.001 | <0.001 |
| Brain parenchymal fraction | White − South Asian [B: UK Biobank] | −0.5817 | 0.0929 | <0.001 | <0.001 |
| Brain parenchymal fraction | White − Southeast Asian [P] | −0.3406 | 0.1114 | 0.002 | 0.006 |
| Brain parenchymal fraction | White − Black [B: UK Biobank] | −0.4571 | 0.1004 | <0.001 | <0.001 |
| Brain parenchymal fraction | East Asian − South Asian [B: EDIS; SLAS; UK Biobank] | −0.1827 | 0.0620 | 0.003 | 0.008 |
| Brain parenchymal fraction | East Asian − Southeast Asian [B: EDIS; SLAS] | 0.0584 | 0.0727 | 0.42 | 0.525 |
| Brain parenchymal fraction | East Asian − Black [B: UK Biobank] | −0.0581 | 0.0960 | 0.55 | 0.643 |
| Brain parenchymal fraction | South Asian − Southeast Asian [B: EDIS; SLAS] | 0.2411 | 0.0742 | 0.001 | 0.003 |
| Brain parenchymal fraction | South Asian − Black [B: UK Biobank] | 0.1246 | 0.0928 | 0.18 | 0.267 |
| Brain parenchymal fraction | Southeast Asian − Black [P] | −0.1165 | 0.1114 | 0.30 | 0.393 |
| Hippocampal volume | White − East Asian [B: UK Biobank] | 0.0974 | 0.0925 | 0.29 | 0.393 |
| Hippocampal volume | White − South Asian [B: UK Biobank] | 0.4697 | 0.0893 | <0.001 | <0.001 |
| Hippocampal volume | White − Southeast Asian [P] | 0.3793 | 0.1066 | <0.001 | 0.001 |
| Hippocampal volume | White − Black [B: UK Biobank] | 0.2731 | 0.0966 | 0.005 | 0.011 |
| Hippocampal volume | East Asian − South Asian [B: EDIS; SLAS; UK Biobank] | 0.3723 | 0.0597 | <0.001 | <0.001 |
| Hippocampal volume | East Asian − Southeast Asian [B: EDIS; SLAS] | 0.2820 | 0.0691 | <0.001 | <0.001 |
| Hippocampal volume | East Asian − Black [B: UK Biobank] | 0.1757 | 0.0924 | 0.06 | 0.100 |
| Hippocampal volume | South Asian − Southeast Asian [B: EDIS; SLAS] | −0.0904 | 0.0706 | 0.20 | 0.292 |
| Hippocampal volume | South Asian − Black [B: UK Biobank] | −0.1966 | 0.0893 | 0.03 | 0.054 |
| Hippocampal volume | Southeast Asian − Black [P] | −0.1063 | 0.1066 | 0.32 | 0.418 |
| Accumbens volume | White − East Asian [B: UK Biobank] | 0.1947 | 0.1073 | 0.07 | 0.119 |
| Accumbens volume | White − South Asian [B: UK Biobank] | 0.3152 | 0.0991 | 0.001 | 0.004 |
| Accumbens volume | White − Southeast Asian [P] | 0.2185 | 0.2837 | 0.44 | 0.543 |
| Accumbens volume | White − Black [B: UK Biobank] | 0.3847 | 0.1012 | <0.001 | <0.001 |
| Accumbens volume | East Asian − South Asian [B: SLAS; UK Biobank] | 0.1205 | 0.1005 | 0.23 | 0.317 |
| Accumbens volume | East Asian − Southeast Asian [B: SLAS] | 0.0238 | 0.2645 | 0.93 | 0.945 |
| Accumbens volume | East Asian − Black [B: UK Biobank] | 0.1900 | 0.1069 | 0.08 | 0.127 |
| Accumbens volume | South Asian − Southeast Asian [B: SLAS] | −0.0967 | 0.2799 | 0.73 | 0.804 |
| Accumbens volume | South Asian − Black [B: UK Biobank] | 0.0695 | 0.0992 | 0.48 | 0.586 |
| Accumbens volume | Southeast Asian − Black [P] | 0.1662 | 0.2835 | 0.56 | 0.655 |
| Putamen volume | White − East Asian [B: UK Biobank] | −0.0196 | 0.1046 | 0.85 | 0.900 |
| Putamen volume | White − South Asian [B: UK Biobank] | 0.4727 | 0.0966 | <0.001 | <0.001 |
| Putamen volume | White − Southeast Asian [P] | 0.4050 | 0.2764 | 0.14 | 0.220 |
| Putamen volume | White − Black [B: UK Biobank] | 0.4370 | 0.0986 | <0.001 | <0.001 |
| Putamen volume | East Asian − South Asian [B: SLAS; UK Biobank] | 0.4923 | 0.0979 | <0.001 | <0.001 |
| Putamen volume | East Asian − Southeast Asian [B: SLAS] | 0.4247 | 0.2577 | 0.10 | 0.160 |
| Putamen volume | East Asian − Black [B: UK Biobank] | 0.4567 | 0.1042 | <0.001 | <0.001 |
| Putamen volume | South Asian − Southeast Asian [B: SLAS] | −0.0677 | 0.2727 | 0.80 | 0.858 |
| Putamen volume | South Asian − Black [B: UK Biobank] | −0.0357 | 0.0966 | 0.71 | 0.794 |
| Putamen volume | Southeast Asian − Black [P] | 0.0320 | 0.2763 | 0.91 | 0.937 |
| Amygdala volume | White − East Asian [B: UK Biobank] | 0.5877 | 0.1043 | <0.001 | <0.001 |
| Amygdala volume | White − South Asian [B: UK Biobank] | 0.4483 | 0.0963 | <0.001 | <0.001 |
| Amygdala volume | White − Southeast Asian [P] | 0.8113 | 0.2756 | 0.003 | 0.008 |
| Amygdala volume | White − Black [B: UK Biobank] | 0.4623 | 0.0983 | <0.001 | <0.001 |
| Amygdala volume | East Asian − South Asian [B: SLAS; UK Biobank] | −0.1394 | 0.0977 | 0.15 | 0.235 |
| Amygdala volume | East Asian − Southeast Asian [B: SLAS] | 0.2236 | 0.2570 | 0.38 | 0.495 |
| Amygdala volume | East Asian − Black [B: UK Biobank] | −0.1254 | 0.1039 | 0.23 | 0.317 |
| Amygdala volume | South Asian − Southeast Asian [B: SLAS] | 0.3630 | 0.2719 | 0.18 | 0.269 |
| Amygdala volume | South Asian − Black [B: UK Biobank] | 0.0140 | 0.0964 | 0.88 | 0.926 |
| Amygdala volume | Southeast Asian − Black [P] | −0.3490 | 0.2755 | 0.21 | 0.297 |
| Thalamic volume | White − East Asian [B: UK Biobank] | 0.3826 | 0.1011 | <0.001 | <0.001 |
| Thalamic volume | White − South Asian [B: UK Biobank] | 0.7954 | 0.0934 | <0.001 | <0.001 |
| Thalamic volume | White − Southeast Asian [P] | 0.9844 | 0.2672 | <0.001 | <0.001 |
| Thalamic volume | White − Black [B: UK Biobank] | 0.0304 | 0.0954 | 0.75 | 0.816 |
| Thalamic volume | East Asian − South Asian [B: SLAS; UK Biobank] | 0.4129 | 0.0947 | <0.001 | <0.001 |
| Thalamic volume | East Asian − Southeast Asian [B: SLAS] | 0.6018 | 0.2492 | 0.02 | 0.032 |
| Thalamic volume | East Asian − Black [B: UK Biobank] | −0.3522 | 0.1007 | <0.001 | 0.001 |
| Thalamic volume | South Asian − Southeast Asian [B: SLAS] | 0.1890 | 0.2637 | 0.47 | 0.577 |
| Thalamic volume | South Asian − Black [B: UK Biobank] | −0.7650 | 0.0934 | <0.001 | <0.001 |
| Thalamic volume | Southeast Asian − Black [P] | −0.9540 | 0.2671 | <0.001 | 0.001 |
| Global cognition (3-domain composite) | White − East Asian [B: UK Biobank] | 0.5216 | 0.1288 | <0.001 | <0.001 |
| Global cognition (3-domain composite) | White − South Asian [B: UK Biobank] | 0.5852 | 0.1257 | <0.001 | <0.001 |
| Global cognition (3-domain composite) | White − Southeast Asian [P] | 1.3261 | 0.1427 | <0.001 | <0.001 |
| Global cognition (3-domain composite) | White − Black [B: UK Biobank] | 0.9105 | 0.1388 | <0.001 | <0.001 |
| Global cognition (3-domain composite) | East Asian − South Asian [B: EDIS; SLAS; UK Biobank] | 0.0636 | 0.0751 | 0.40 | 0.503 |
| Global cognition (3-domain composite) | East Asian − Southeast Asian [B: EDIS] | 0.8045 | 0.0848 | <0.001 | <0.001 |
| Global cognition (3-domain composite) | East Asian − Black [B: UK Biobank] | 0.3889 | 0.1354 | 0.004 | 0.010 |
| Global cognition (3-domain composite) | South Asian − Southeast Asian [B: EDIS] | 0.7409 | 0.0831 | <0.001 | <0.001 |
| Global cognition (3-domain composite) | South Asian − Black [B: UK Biobank] | 0.3253 | 0.1325 | 0.01 | 0.029 |
| Global cognition (3-domain composite) | Southeast Asian − Black [P] | −0.4156 | 0.1488 | 0.005 | 0.012 |
| Processing speed | White − East Asian [B: UK Biobank] | 0.4705 | 0.1291 | <0.001 | <0.001 |
| Processing speed | White − South Asian [B: UK Biobank] | 0.6767 | 0.1257 | <0.001 | <0.001 |
| Processing speed | White − Southeast Asian [P] | 1.2404 | 0.1434 | <0.001 | <0.001 |
| Processing speed | White − Black [B: UK Biobank] | 0.7892 | 0.1380 | <0.001 | <0.001 |
| Processing speed | East Asian − South Asian [B: EDIS; SLAS; UK Biobank] | 0.2061 | 0.0762 | 0.007 | 0.015 |
| Processing speed | East Asian − Southeast Asian [B: EDIS] | 0.7698 | 0.0860 | <0.001 | <0.001 |
| Processing speed | East Asian − Black [B: UK Biobank] | 0.3186 | 0.1349 | 0.02 | 0.037 |
| Processing speed | South Asian − Southeast Asian [B: EDIS] | 0.5637 | 0.0845 | <0.001 | <0.001 |
| Processing speed | South Asian − Black [B: UK Biobank] | 0.1125 | 0.1315 | 0.39 | 0.503 |
| Processing speed | Southeast Asian − Black [P] | −0.4512 | 0.1486 | 0.002 | 0.006 |
| Memory | White − East Asian [B: UK Biobank] | 0.2136 | 0.1201 | 0.08 | 0.127 |
| Memory | White − South Asian [B: UK Biobank] | 0.1621 | 0.1167 | 0.16 | 0.250 |
| Memory | White − Southeast Asian [P] | 0.7187 | 0.1333 | <0.001 | <0.001 |
| Memory | White − Black [B: UK Biobank] | 0.4196 | 0.1274 | <0.001 | 0.003 |
| Memory | East Asian − South Asian [B: EDIS; SLAS; UK Biobank] | −0.0515 | 0.0710 | 0.47 | 0.573 |
| Memory | East Asian − Southeast Asian [B: EDIS] | 0.5051 | 0.0800 | <0.001 | <0.001 |
| Memory | East Asian − Black [B: UK Biobank] | 0.2060 | 0.1243 | 0.10 | 0.158 |
| Memory | South Asian − Southeast Asian [B: EDIS] | 0.5566 | 0.0787 | <0.001 | <0.001 |
| Memory | South Asian − Black [B: UK Biobank] | 0.2575 | 0.1210 | 0.03 | 0.062 |
| Memory | Southeast Asian − Black [P] | −0.2991 | 0.1372 | 0.03 | 0.056 |
| Executive function | White − East Asian [B: UK Biobank] | 0.6060 | 0.1267 | <0.001 | <0.001 |
| Executive function | White − South Asian [B: UK Biobank] | 0.5958 | 0.1236 | <0.001 | <0.001 |
| Executive function | White − Southeast Asian [P] | 1.1421 | 0.1406 | <0.001 | <0.001 |
| Executive function | White − Black [B: UK Biobank] | 0.9145 | 0.1370 | <0.001 | <0.001 |
| Executive function | East Asian − South Asian [B: EDIS; SLAS; UK Biobank] | −0.0103 | 0.0743 | 0.89 | 0.928 |
| Executive function | East Asian − Southeast Asian [B: EDIS] | 0.5360 | 0.0839 | <0.001 | <0.001 |
| Executive function | East Asian − Black [B: UK Biobank] | 0.3085 | 0.1335 | 0.02 | 0.042 |
| Executive function | South Asian − Southeast Asian [B: EDIS] | 0.5463 | 0.0823 | <0.001 | <0.001 |
| Executive function | South Asian − Black [B: UK Biobank] | 0.3187 | 0.1306 | 0.01 | 0.030 |
| Executive function | Southeast Asian − Black [P] | −0.2275 | 0.1468 | 0.12 | 0.189 |
| Language | White − East Asian [P] | NA | NA | NA | NA (non-estimable) |
| Language | White − South Asian [P] | NA | NA | NA | NA (non-estimable) |
| Language | White − Southeast Asian [P] | NA | NA | NA | NA (non-estimable) |
| Language | White − Black [NE] | NA | NA | NA | NA (non-estimable) |
| Language | East Asian − South Asian [B: EDIS] | −0.1359 | 0.0859 | 0.11 | 0.179 |
| Language | East Asian − Southeast Asian [B: EDIS] | −0.0388 | 0.0868 | 0.65 | 0.749 |
| Language | East Asian − Black [NE] | NA | NA | NA | NA (non-estimable) |
| Language | South Asian − Southeast Asian [B: EDIS] | 0.0971 | 0.0852 | 0.25 | 0.346 |
| Language | South Asian − Black [NE] | NA | NA | NA | NA (non-estimable) |
| Language | Southeast Asian − Black [NE] | NA | NA | NA | NA (non-estimable) |

Every pair among the five contrast groups (White, East Asian, South Asian, Southeast Asian, Black) is reported once, in a fixed order; the estimate is the first-named group minus the second-named group (prevalence difference in proportion units for diabetes, hypertension and high cholesterol; kg/m² for BMI; years for education; within-cohort SD units for WMH, volumes and cognition), from the additive model with cohort, age at assessment and sex (equal-weight cohort marginal means, as in eTable 16). The identification class in brackets is read from the same complete-case support: B = bridge-identified (both groups observed with at least 5 participants each in the named cohort(s)); P = partially identified (both groups in the study but never in the same cohort for this outcome, so the contrast rests on cohort-adjusted pooling alone); NE = not estimable (one group absent from every contributing cohort). FDR q is Benjamini–Hochberg across the 223 estimable pair-by-outcome contrasts as one family (m=223); the 67 contrasts among White, East Asian and South Asian give the same conclusions under this larger family as under a 67-contrast family (38 of 67 at q < 0.05 under both). Cognitive contrasts depend on cohort and measurement context, and their harmonised scores are standardised within cohort on age, sex and education, so they are shown without substantive interpretation. Participants of Mixed ethnicity (n=143) and other unclassified participants are excluded from contrasts. Bridge-only estimates, concordance and head-size handling for the headline contrasts are in eTable 22. The B/P/NE codes in this table require model-specific complete cases and at least 5 participants in each group within a bridging cohort; they differ from the A–D availability codes in eTable 20.

#### eTable 19. Automated PVS and Visually Rated Lacune Count Contrasts Across Ethnoracial Groups

| **Outcome** | **Contrast** | **Rate ratio** | ***P* value** | **FDR q** |
| --- | --- | --- | --- | --- |
| Basal-ganglia PVS count | White / East Asian | 0.9912 | 0.86 | 0.988 |
| Basal-ganglia PVS count | White / South Asian | 1.2781 | 0.02 | 0.138 |
| Basal-ganglia PVS count | East Asian / South Asian | 1.2894 | 0.02 | 0.138 |
| Centrum-semiovale PVS count | White / East Asian | 1.0459 | 0.62 | 0.930 |
| Centrum-semiovale PVS count | White / South Asian | 1.0026 | 0.99 | 0.988 |
| Centrum-semiovale PVS count | East Asian / South Asian | 0.9586 | 0.82 | 0.988 |
| Total PVS count | White / East Asian | 1.0041 | 0.93 | 0.988 |
| Total PVS count | White / South Asian | 1.1785 | 0.09 | 0.324 |
| Total PVS count | East Asian / South Asian | 1.1736 | 0.11 | 0.324 |
| Lacune count | White / East Asian | 1.1544 | 0.30 | 0.600 |
| Lacune count | White / South Asian | 0.8845 | 0.53 | 0.902 |
| Lacune count | East Asian / South Asian | 0.7662 | 0.16 | 0.379 |
| Lacune count | White / Black | 1.1163 | 0.75 | NA (descriptive; UK Biobank only) |
| Lacune count | East Asian / Black | 0.9739 | 0.94 | NA (descriptive; UK Biobank only) |
| Lacune count | South Asian / Black | 1.2741 | 0.52 | NA (descriptive; UK Biobank only) |
| Lacune count | White / Southeast Asian | 0.4390 | <0.001 | NA (descriptive; EDIS and SLAS only) |
| Lacune count | East Asian / Southeast Asian | 0.3804 | <0.001 | NA (descriptive; EDIS and SLAS only) |
| Lacune count | South Asian / Southeast Asian | 0.5039 | 0.002 | NA (descriptive; EDIS and SLAS only) |

Count-profile rate ratios were estimated with negative-binomial models adjusted for age, sex, and education, without a cohort term. None met the displayed FDR threshold. The rating resource includes 7 centrally rated non–UK Biobank cohorts, UK Biobank and, for lacunes only, EDIS (cohort-rated); model contributions vary by measure. White–Asian count contrasts have within-cohort support only in UK Biobank, and East Asian–South Asian contrasts in UK Biobank and SLAS (and, for lacunes, EDIS). Black and Southeast Asian comparisons are descriptive. Southeast Asian lacune counts come from EDIS and SLAS (315 participants); without a cohort term these contrasts also reflect differences between cohorts. With cohort adjustment (eTable 16), Southeast Asian participants had more lacunes than East Asian (rate ratio, East Asian/Southeast Asian, 0.63; 95% CI, 0.41–0.95) and South Asian participants (0.59; 95% CI, 0.38–0.91); these comparisons are descriptive and outside the FDR families. Sensitivity models adding cohort to these models were also fitted (rate ratios not tabulated). For the White–South Asian lacune contrast, the rate ratio changed from 0.884 without cohort adjustment to 0.717 with cohort adjustment; neither met its FDR threshold. This model dependence and sparse overlap preclude a biological interpretation or an equivalence claim.

#### eTable 20. Outcome-Specific Cohort-by-Ethnoracial-Group Bridge Ledger

| **Outcome** | **Contrast** | **Cohorts with group 1 (k)** | **Cohorts with group 2 (k)** | **Bridging cohorts (k)** | **Identification class** |
| --- | --- | --- | --- | --- | --- |
| Accumbens volume | East Asian vs South Asian | 6 | 3 | SLAS; UK Biobank (2) | A, multi-cohort bridged |
| Accumbens volume | White vs East Asian | 5 | 6 | UK Biobank (1) | B, single-cohort bridged |
| Accumbens volume | White vs South Asian | 5 | 3 | UK Biobank (1) | B, single-cohort bridged |
| Amygdala volume | East Asian vs South Asian | 6 | 3 | SLAS; UK Biobank (2) | A, multi-cohort bridged |
| Amygdala volume | White vs East Asian | 5 | 6 | UK Biobank (1) | B, single-cohort bridged |
| Amygdala volume | White vs South Asian | 5 | 3 | UK Biobank (1) | B, single-cohort bridged |
| Brain parenchymal fraction | East Asian vs South Asian | 8 | 4 | EDIS; SLAS; UK Biobank (3) | A, multi-cohort bridged |
| Brain parenchymal fraction | White vs East Asian | 5 | 8 | UK Biobank (1) | B, single-cohort bridged |
| Brain parenchymal fraction | White vs South Asian | 5 | 4 | UK Biobank (1) | B, single-cohort bridged |
| Cortical thickness | East Asian vs South Asian | 6 | 3 | SLAS; UK Biobank (2) | A, multi-cohort bridged |
| Cortical thickness | White vs East Asian | 5 | 6 | UK Biobank (1) | B, single-cohort bridged |
| Cortical thickness | White vs South Asian | 5 | 3 | UK Biobank (1) | B, single-cohort bridged |
| Hippocampal volume | East Asian vs South Asian | 7 | 4 | EDIS; SLAS; UK Biobank (3) | A, multi-cohort bridged |
| Hippocampal volume | White vs East Asian | 5 | 7 | UK Biobank (1) | B, single-cohort bridged |
| Hippocampal volume | White vs South Asian | 5 | 4 | UK Biobank (1) | B, single-cohort bridged |
| Putamen volume | East Asian vs South Asian | 6 | 3 | SLAS; UK Biobank (2) | A, multi-cohort bridged |
| Putamen volume | White vs East Asian | 5 | 6 | UK Biobank (1) | B, single-cohort bridged |
| Putamen volume | White vs South Asian | 5 | 3 | UK Biobank (1) | B, single-cohort bridged |
| Subcortical grey matter | East Asian vs South Asian | 6 | 3 | SLAS; UK Biobank (2) | A, multi-cohort bridged |
| Subcortical grey matter | White vs East Asian | 5 | 6 | UK Biobank (1) | B, single-cohort bridged |
| Subcortical grey matter | White vs South Asian | 5 | 3 | UK Biobank (1) | B, single-cohort bridged |
| Thalamic volume | East Asian vs South Asian | 6 | 3 | SLAS; UK Biobank (2) | A, multi-cohort bridged |
| Thalamic volume | White vs East Asian | 5 | 6 | UK Biobank (1) | B, single-cohort bridged |
| Thalamic volume | White vs South Asian | 5 | 3 | UK Biobank (1) | B, single-cohort bridged |
| Total grey matter | East Asian vs South Asian | 8 | 4 | EDIS; SLAS; UK Biobank (3) | A, multi-cohort bridged |
| Total grey matter | White vs East Asian | 5 | 8 | UK Biobank (1) | B, single-cohort bridged |
| Total grey matter | White vs South Asian | 5 | 4 | UK Biobank (1) | B, single-cohort bridged |
| Cerebral white matter volume | East Asian vs South Asian | 8 | 4 | EDIS; SLAS; UK Biobank (3) | A, multi-cohort bridged |
| Cerebral white matter volume | White vs East Asian | 5 | 8 | UK Biobank (1) | B, single-cohort bridged |
| Cerebral white matter volume | White vs South Asian | 5 | 4 | UK Biobank (1) | B, single-cohort bridged |
| Periventricular WMH | East Asian vs South Asian | 4 | 2 | SLAS; UK Biobank (2) | A, multi-cohort bridged |
| Periventricular WMH | White vs East Asian | 4 | 4 | UK Biobank (1) | B, single-cohort bridged |
| Periventricular WMH | White vs South Asian | 4 | 2 | UK Biobank (1) | B, single-cohort bridged |
| Whole-brain WMH | East Asian vs South Asian | 6 | 3 | EDIS; SLAS; UK Biobank (3) | A, multi-cohort bridged |
| Whole-brain WMH | White vs East Asian | 4 | 6 | UK Biobank (1) | B, single-cohort bridged |
| Whole-brain WMH | White vs South Asian | 4 | 3 | UK Biobank (1) | B, single-cohort bridged |
| Deep WMH | East Asian vs South Asian | 4 | 2 | SLAS; UK Biobank (2) | A, multi-cohort bridged |
| Deep WMH | White vs East Asian | 4 | 4 | UK Biobank (1) | B, single-cohort bridged |
| Deep WMH | White vs South Asian | 4 | 2 | UK Biobank (1) | B, single-cohort bridged |
| Executive function | East Asian vs South Asian | 6 | 3 | EDIS; SLAS; UK Biobank (3) | A, multi-cohort bridged |
| Executive function | White vs East Asian | 5 | 6 | UK Biobank (1) | B, single-cohort bridged |
| Executive function | White vs South Asian | 5 | 3 | UK Biobank (1) | B, single-cohort bridged |
| Global cognition (3-domain composite) | East Asian vs South Asian | 5 | 3 | EDIS; SLAS; UK Biobank (3) | A, multi-cohort bridged |
| Global cognition (3-domain composite) | White vs East Asian | 5 | 5 | UK Biobank (1) | B, single-cohort bridged |
| Global cognition (3-domain composite) | White vs South Asian | 5 | 3 | UK Biobank (1) | B, single-cohort bridged |
| Global cognition (screening score) | East Asian vs South Asian | 7 | 3 | EDIS; SLAS (2) | A, multi-cohort bridged |
| Global cognition (screening score) | White vs East Asian | 4 | 7 | none (0) | D, non-estimable |
| Global cognition (screening score) | White vs South Asian | 4 | 3 | none (0) | D, non-estimable |
| Language | East Asian vs South Asian | 5 | 3 | EDIS; SLAS (2) | A, multi-cohort bridged |
| Language | White vs East Asian | 4 | 5 | none (0) | D, non-estimable |
| Language | White vs South Asian | 4 | 3 | none (0) | D, non-estimable |
| Memory | East Asian vs South Asian | 6 | 4 | EDIS; SLAS; UK Biobank (3) | A, multi-cohort bridged |
| Memory | White vs East Asian | 5 | 6 | UK Biobank (1) | B, single-cohort bridged |
| Memory | White vs South Asian | 5 | 4 | UK Biobank (1) | B, single-cohort bridged |
| Processing speed | East Asian vs South Asian | 6 | 3 | EDIS; SLAS; UK Biobank (3) | A, multi-cohort bridged |
| Processing speed | White vs East Asian | 5 | 6 | UK Biobank (1) | B, single-cohort bridged |
| Processing speed | White vs South Asian | 5 | 3 | UK Biobank (1) | B, single-cohort bridged |
| APOE epsilon4 carrier | East Asian vs South Asian | 6 | 4 | EDIS; SLAS; UK Biobank (3) | A, multi-cohort bridged |
| APOE epsilon4 carrier | White vs East Asian | 5 | 6 | UK Biobank (1) | B, single-cohort bridged |
| APOE epsilon4 carrier | White vs South Asian | 5 | 4 | UK Biobank (1) | B, single-cohort bridged |
| Body mass index | East Asian vs South Asian | 5 | 3 | SLAS; UK Biobank (2) | A, multi-cohort bridged |
| Body mass index | White vs East Asian | 5 | 5 | UK Biobank (1) | B, single-cohort bridged |
| Body mass index | White vs South Asian | 5 | 3 | UK Biobank (1) | B, single-cohort bridged |
| Current depression | East Asian vs South Asian | 7 | 4 | EDIS; SLAS; UK Biobank (3) | A, multi-cohort bridged |
| Current depression | White vs East Asian | 4 | 7 | UK Biobank (1) | B, single-cohort bridged |
| Current depression | White vs South Asian | 4 | 4 | UK Biobank (1) | B, single-cohort bridged |
| Diabetes | East Asian vs South Asian | 8 | 4 | EDIS; SLAS; UK Biobank (3) | A, multi-cohort bridged |
| Diabetes | White vs East Asian | 5 | 8 | UK Biobank (1) | B, single-cohort bridged |
| Diabetes | White vs South Asian | 5 | 4 | UK Biobank (1) | B, single-cohort bridged |
| Education, years | East Asian vs South Asian | 8 | 4 | EDIS; SLAS; UK Biobank (3) | A, multi-cohort bridged |
| Education, years | White vs East Asian | 5 | 8 | UK Biobank (1) | B, single-cohort bridged |
| Education, years | White vs South Asian | 5 | 4 | UK Biobank (1) | B, single-cohort bridged |
| High cholesterol | East Asian vs South Asian | 7 | 4 | EDIS; SLAS; UK Biobank (3) | A, multi-cohort bridged |
| High cholesterol | White vs East Asian | 5 | 7 | UK Biobank (1) | B, single-cohort bridged |
| High cholesterol | White vs South Asian | 5 | 4 | UK Biobank (1) | B, single-cohort bridged |
| Hypertension | East Asian vs South Asian | 8 | 4 | EDIS; SLAS; UK Biobank (3) | A, multi-cohort bridged |
| Hypertension | White vs East Asian | 5 | 8 | UK Biobank (1) | B, single-cohort bridged |
| Hypertension | White vs South Asian | 5 | 4 | UK Biobank (1) | B, single-cohort bridged |

For every Aim 1 outcome and each primary pairwise contrast, the table reports how many cohorts contain each compared group and how many contain both. Class A denotes two or more bridging cohorts, class B exactly one, class C a connected design with no direct overlap, and class D a disconnected design in which the contrast is not estimable. Of 78 outcome-by-contrast combinations, 26 East Asian-South Asian contrasts are class A (two or more bridging cohorts among UK Biobank, EDIS and SLAS) and 0 are class B (one of them); 48 White contrasts are class B, bridged by UK Biobank alone; 4 are class D; none is class C. SLAS, linked through its participant number, bridges 26 combinations; KLOSCAD is a single-group cohort and bridges none; its scans are linked to clinical records through the scan identifier (eMethods 1). The class D combinations involve two non-headline outcomes (the screening global cognition score and language), for which the models are rank-deficient and the White contrasts were reported as non-estimable rather than estimated. No headline contrast is class C or class D. Current depression is not substantively interpreted because the measures are not equivalent across cohorts; its implemented tests remain in their original correction families (eTable 13).

#### eTable 21. Selected Head-Size Sensitivity Analyses for Gross Brain Volumes

| **Outcome** | **Contrast** | **Model** | **Difference, SD** | ***P* value** | **FDR q** | **N** |
| --- | --- | --- | --- | --- | --- | --- |
| Total grey-matter volume | White – East Asian | T0: cohort + age + sex | 0.471 | <0.001 | <0.001 | 5241 |
| Total grey-matter volume | White – South Asian | T0: cohort + age + sex | 0.928 | <0.001 | <0.001 | 5241 |
| Total grey-matter volume | East Asian – South Asian | T0: cohort + age + sex | 0.456 | <0.001 | <0.001 | 5241 |
| Total grey-matter volume | White – East Asian | T1: + eTIV | 0.270 | <0.001 | <0.001 | 5241 |
| Total grey-matter volume | White – South Asian | T1: + eTIV | 0.493 | <0.001 | <0.001 | 5241 |
| Total grey-matter volume | East Asian – South Asian | T1: + eTIV | 0.223 | <0.001 | <0.001 | 5241 |
| Hippocampal volume | White – East Asian | T0: cohort + age + sex | 0.098 | 0.29 | 0.310 | 5108 |
| Hippocampal volume | White – South Asian | T0: cohort + age + sex | 0.470 | <0.001 | <0.001 | 5108 |
| Hippocampal volume | East Asian – South Asian | T0: cohort + age + sex | 0.372 | <0.001 | <0.001 | 5108 |
| Hippocampal volume | White – East Asian | T1: + eTIV | -0.019 | 0.83 | 0.828 | 5107 |
| Hippocampal volume | White – South Asian | T1: + eTIV | 0.217 | 0.01 | 0.019 | 5107 |
| Hippocampal volume | East Asian – South Asian | T1: + eTIV | 0.236 | <0.001 | <0.001 | 5107 |

Positive differences indicate higher adjusted volume in the first-named group. T1 adds estimated total intracranial volume (eTIV) to the T0 model. FDR *q* values are within the corresponding sensitivity tier.

#### eTable 22. Pooled Cohort-Adjusted Versus Bridge-Only Group Contrasts for WMH and Structural Volumes, Without (H1) and With (H2) Intracranial Volume

| **Outcome** | **Contrast** | **Pooled estimate, SD (95% CI), H1** | **Bridge-only estimate, SD (95% CI), H1** | **Concordance, H1** | **Pooled estimate, SD (95% CI), H2** | **Bridge-only estimate, SD (95% CI), H2** | **Concordance, H2** |
| --- | --- | --- | --- | --- | --- | --- | --- |
| Whole-brain WMH | White − East Asian | 0.052 (−0.139 to 0.243) | 0.063 (-0.138 to 0.265) | concordant | −0.016 (−0.204 to 0.172) | -0.015 (-0.222 to 0.191) | concordant |
| Whole-brain WMH | White − South Asian | 0.282 (0.097 to 0.466) | 0.223 (0.039 to 0.406) | concordant | 0.136 (−0.047 to 0.319) | 0.029 (-0.175 to 0.232) | concordant |
| Whole-brain WMH | East Asian − South Asian | 0.230 (0.106 to 0.353) | 0.224 (-0.133 to 0.581) | concordant | 0.152 (0.030 to 0.273) | 0.123 (-0.130 to 0.376) | concordant |
| Periventricular WMH | White − East Asian | 0.142 (−0.071 to 0.355) | 0.089 (-0.112 to 0.290) | concordant | 0.077 (−0.133 to 0.286) | 0.002 (-0.204 to 0.207) | concordant |
| Periventricular WMH | White − South Asian | 0.265 (0.069 to 0.461) | 0.274 (0.090 to 0.457) | concordant | 0.137 (−0.058 to 0.331) | 0.057 (-0.145 to 0.260) | concordant |
| Periventricular WMH | East Asian − South Asian | 0.123 (−0.076 to 0.322) | 0.119 (-0.532 to 0.771) | concordant | 0.060 (−0.136 to 0.257) | 0.037 (-0.253 to 0.328) | concordant |
| Deep WMH | White − East Asian | 0.036 (−0.180 to 0.253) | 0.008 (-0.206 to 0.222) | concordant | −0.023 (−0.236 to 0.191) | -0.046 (-0.267 to 0.175) | concordant |
| Deep WMH | White − South Asian | 0.102 (−0.098 to 0.302) | 0.092 (-0.100 to 0.284) | concordant | −0.017 (−0.215 to 0.182) | -0.033 (-0.249 to 0.183) | concordant |
| Deep WMH | East Asian − South Asian | 0.066 (−0.137 to 0.269) | 0.119 (-0.295 to 0.534) | concordant | 0.006 (−0.194 to 0.206) | 0.048 (-0.494 to 0.590) | concordant |
| Total grey matter | White − East Asian | 0.470 (0.300 to 0.641) | 0.500 (0.322 to 0.678) | concordant | 0.272 (0.131 to 0.412) | 0.133 (0.029 to 0.236) | concordant |
| Total grey matter | White − South Asian | 0.928 (0.763 to 1.092) | 0.907 (0.749 to 1.066) | concordant | 0.497 (0.360 to 0.633) | 0.237 (0.137 to 0.337) | discordant (changed) |
| Total grey matter | East Asian − South Asian | 0.457 (0.347 to 0.567) | 0.396 (0.237 to 0.554) | concordant | 0.225 (0.134 to 0.316) | 0.042 (-0.381 to 0.464) | concordant |
| Subcortical grey matter | White − East Asian | 0.213 (0.019 to 0.408) | 0.175 (-0.012 to 0.362) | concordant | 0.025 (-0.142 to 0.191) | -0.163 (-0.296 to -0.030) | discordant (changed) |
| Subcortical grey matter | White − South Asian | 0.715 (0.536 to 0.895) | 0.720 (0.552 to 0.888) | concordant | 0.341 (0.187 to 0.495) | 0.104 (-0.028 to 0.236) | attenuated (changed) |
| Subcortical grey matter | East Asian − South Asian | 0.502 (0.320 to 0.684) | 0.511 (-0.050 to 1.071) | concordant | 0.317 (0.161 to 0.472) | 0.268 (-0.359 to 0.895) | concordant |
| Cerebral white matter | White − East Asian | -0.226 (-0.404 to -0.048) | 0.080 (-0.127 to 0.288) | discordant | -0.422 (-0.572 to -0.271) | 0.000 (-0.213 to 0.213) | discordant |
| Cerebral white matter | White − South Asian | 0.107 (-0.065 to 0.279) | -0.066 (-0.263 to 0.131) | discordant | -0.317 (-0.464 to -0.171) | -0.215 (-0.435 to 0.006) | concordant (changed) |
| Cerebral white matter | East Asian − South Asian | 0.333 (0.218 to 0.448) | 0.246 (-0.590 to 1.082) | concordant | 0.104 (0.007 to 0.202) | -0.021 (-0.346 to 0.303) | discordant (changed) |
| Hippocampal volume | White − East Asian | 0.097 (-0.084 to 0.279) | 0.108 (-0.109 to 0.325) | concordant | -0.019 (-0.191 to 0.154) | -0.141 (-0.341 to 0.059) | concordant |
| Hippocampal volume | White − South Asian | 0.470 (0.295 to 0.645) | 0.387 (0.197 to 0.577) | concordant | 0.218 (0.050 to 0.386) | -0.030 (-0.224 to 0.165) | discordant (changed) |
| Hippocampal volume | East Asian − South Asian | 0.372 (0.255 to 0.489) | 0.363 (-0.038 to 0.765) | concordant | 0.237 (0.125 to 0.349) | 0.189 (-0.176 to 0.554) | concordant |
| Accumbens volume | White − East Asian | 0.195 (-0.016 to 0.405) | 0.212 (-0.003 to 0.426) | concordant | 0.134 (-0.074 to 0.343) | 0.052 (-0.161 to 0.264) | concordant |
| Accumbens volume | White − South Asian | 0.315 (0.121 to 0.510) | 0.317 (0.126 to 0.509) | concordant | 0.196 (0.002 to 0.389) | 0.004 (-0.202 to 0.209) | concordant |
| Accumbens volume | East Asian − South Asian | 0.121 (-0.077 to 0.318) | 0.120 (-0.113 to 0.353) | concordant | 0.061 (-0.134 to 0.256) | 0.004 (-0.046 to 0.053) | concordant |
| Putamen volume | White − East Asian | -0.020 (-0.225 to 0.185) | 0.001 (-0.187 to 0.189) | discordant | -0.142 (-0.336 to 0.053) | -0.210 (-0.384 to -0.036) | concordant (changed) |
| Putamen volume | White − South Asian | 0.473 (0.283 to 0.662) | 0.481 (0.309 to 0.653) | concordant | 0.231 (0.050 to 0.412) | 0.080 (-0.093 to 0.253) | concordant |
| Putamen volume | East Asian − South Asian | 0.492 (0.300 to 0.684) | 0.442 (0.238 to 0.647) | concordant | 0.373 (0.191 to 0.555) | 0.284 (0.219 to 0.349) | concordant |
| Amygdala volume | White − East Asian | 0.588 (0.383 to 0.792) | 0.474 (0.260 to 0.687) | concordant | 0.497 (0.298 to 0.696) | 0.286 (0.079 to 0.493) | attenuated (changed) |
| Amygdala volume | White − South Asian | 0.448 (0.260 to 0.637) | 0.376 (0.191 to 0.561) | concordant | 0.268 (0.083 to 0.453) | 0.079 (-0.120 to 0.278) | concordant |
| Amygdala volume | East Asian − South Asian | -0.139 (-0.331 to 0.052) | 0.077 (-2.840 to 2.995) | discordant | -0.229 (-0.415 to -0.042) | -0.030 (-2.897 to 2.838) | concordant (changed) |
| Thalamic volume | White − East Asian | 0.383 (0.184 to 0.581) | 0.343 (0.153 to 0.533) | concordant | 0.209 (0.034 to 0.384) | 0.036 (-0.114 to 0.187) | concordant |
| Thalamic volume | White − South Asian | 0.795 (0.612 to 0.978) | 0.815 (0.649 to 0.980) | concordant | 0.452 (0.290 to 0.615) | 0.269 (0.126 to 0.412) | concordant |
| Thalamic volume | East Asian − South Asian | 0.413 (0.227 to 0.599) | 0.415 (-0.777 to 1.608) | concordant | 0.243 (0.079 to 0.407) | 0.105 (-2.123 to 2.333) | concordant |

Sensitivity analysis. H1 rows use the headline-contrast estimands (additive cohort + age + sex model with equal cohort weights for the pooled estimate; within-cohort age- and sex-adjusted contrasts in the cohorts that observe both groups, pooled with Knapp–Hartung where more than one, for the bridge-only estimate); H2 rows add intracranial volume to both models and are restricted to participants with intracranial volume. Concordant = same sign, absolute difference < 0.20 SD and overlapping 95% CIs; attenuated = same sign, difference ≥ 0.20 SD; discordant = opposite sign or non-overlapping CIs. 9 of 33 rows change category under H2 (4 concordant to discordant, 3 discordant to concordant, 2 concordant to attenuated). Bridge cohorts: UK Biobank alone for every White–Asian contrast; UK Biobank, EDIS, and SLAS for East Asian–South Asian, varying by outcome.

#### eTable 23. Within-Cohort Whole-Brain WMH Sensitivity Contrasts

| **Cohort** | **Contrast** | **Base difference, SD** | **95% CI** | **P** | **Adjusted difference, SD** | **95% CI** | **P** | **Additional covariate** |
| --- | --- | --- | --- | --- | --- | --- | --- | --- |
| UK Biobank | White – South Asian | 0.224 | 0.036 to 0.412 | 0.02 | 0.235 | 0.028 to 0.442 | 0.03 | Household income band |
| EDIS | East Asian – South Asian | 0.340 | 0.181 to 0.499 | <0.001 | 0.315 | 0.154 to 0.477 | <0.001 | Education years |

These analyses test whether the direction of the principal South Asian WMH contrasts is visible within cohorts that contain the relevant comparison groups. They are sensitivity analyses and are not FDR-promoted primary results.

#### eTable 24. Within-Cohort Group Contrasts Under Four Head-Size Handlings

| **Contrast** | **Outcome (n)** | **H1: no head-size term** | **H2: + intracranial volume** | **H3: WMH / total white matter** | **H4: outcome / intracranial volume** | **Sign or significance across H1–H4** |
| --- | --- | --- | --- | --- | --- | --- |
| UK Biobank White vs South Asian | Whole-brain WMH (n = 359) | 0.21 (0.03 to 0.40); P = 0.02 | -0.00 (-0.21 to 0.20); P = 0.99 | 0.22 (0.03 to 0.41); P = 0.02 | 0.12 (-0.07 to 0.30); P = 0.23 | sign changes |
| UK Biobank White vs South Asian | Periventricular WMH (n = 359) | 0.26 (0.08 to 0.45); P = 0.006 | 0.02 (-0.18 to 0.23); P = 0.81 | 0.27 (0.09 to 0.46); P = 0.005 | 0.17 (-0.02 to 0.35); P = 0.08 | significance changes |
| UK Biobank White vs South Asian | Deep WMH (n = 358) | 0.07 (-0.12 to 0.26); P = 0.48 | -0.05 (-0.27 to 0.16); P = 0.62 | 0.07 (-0.12 to 0.27); P = 0.47 | -0.00 (-0.20 to 0.19); P = 0.96 | sign changes |
| UK Biobank White vs South Asian | Total grey matter (n = 359) | -0.93 (-1.09 to -0.78); P < 0.001 | -0.24 (-0.34 to -0.14); P < 0.001 | — | 0.09 (-0.11 to 0.28); P = 0.39 | sign changes |
| UK Biobank White vs South Asian | Subcortical grey matter (n = 359) | -0.76 (-0.92 to -0.59); P < 0.001 | -0.13 (-0.27 to -0.00); P = 0.05 | — | 0.40 (0.20 to 0.59); P < 0.001 | sign changes |
| UK Biobank White vs South Asian | Hippocampal volume (n = 359) | -0.42 (-0.61 to -0.23); P < 0.001 | -0.01 (-0.20 to 0.19); P = 0.95 | — | 0.39 (0.20 to 0.59); P < 0.001 | sign changes |
| UK Biobank White vs South Asian | Putamen volume (n = 359) | -0.52 (-0.69 to -0.35); P < 0.001 | -0.12 (-0.29 to 0.06); P = 0.19 | — | 0.35 (0.15 to 0.54); P < 0.001 | sign changes |
| UK Biobank White vs South Asian | Thalamic volume (n = 359) | -0.85 (-1.01 to -0.69); P < 0.001 | -0.30 (-0.44 to -0.15); P < 0.001 | — | 0.13 (-0.07 to 0.32); P = 0.20 | sign changes |
| UK Biobank White vs South Asian | Accumbens volume (n = 359) | -0.33 (-0.52 to -0.14); P < 0.001 | -0.01 (-0.22 to 0.20); P = 0.92 | — | 0.05 (-0.14 to 0.25); P = 0.60 | sign changes |
| UK Biobank White vs South Asian | Amygdala volume (n = 359) | -0.39 (-0.58 to -0.21); P < 0.001 | -0.09 (-0.29 to 0.11); P = 0.39 | — | 0.15 (-0.05 to 0.36); P = 0.15 | sign changes |
| UK Biobank White vs South Asian | Cerebral white matter (n = 359) | 0.07 (-0.13 to 0.27); P = 0.50 | 0.23 (0.01 to 0.45); P = 0.05 | — | 0.83 (0.66 to 1.00); P < 0.001 | significance changes |
| UK Biobank White vs South Asian | Basal-ganglia PVS count (n = 359) | 0.10 (-0.19 to 0.40); P = 0.49 | 0.12 (-0.22 to 0.46); P = 0.48 | — | — | stable |
| UK Biobank White vs South Asian | Centrum-semiovale PVS count (n = 359) | -0.56 (-1.18 to 0.05); P = 0.07 | -0.63 (-1.33 to 0.08); P = 0.08 | — | — | stable |
| UK Biobank White vs South Asian | Total PVS count (n = 359) | -0.06 (-0.33 to 0.22); P = 0.67 | -0.05 (-0.36 to 0.27); P = 0.77 | — | — | stable |
| UK Biobank White vs South Asian | Lacune count (n = 359) | -0.15 (-1.20 to 0.90); P = 0.78 | -0.39 (-1.58 to 0.80); P = 0.52 | — | — | stable |
| UK Biobank White vs Chinese | Whole-brain WMH (n = 310) | 0.04 (-0.16 to 0.25); P = 0.69 | -0.06 (-0.28 to 0.15); P = 0.55 | 0.04 (-0.17 to 0.24); P = 0.73 | -0.02 (-0.22 to 0.18); P = 0.84 | sign changes |
| UK Biobank White vs Chinese | Periventricular WMH (n = 310) | 0.07 (-0.14 to 0.27); P = 0.51 | -0.05 (-0.26 to 0.16); P = 0.66 | 0.06 (-0.14 to 0.26); P = 0.55 | 0.01 (-0.20 to 0.21); P = 0.95 | sign changes |
| UK Biobank White vs Chinese | Deep WMH (n = 310) | -0.00 (-0.22 to 0.21); P = 0.96 | -0.08 (-0.30 to 0.15); P = 0.51 | -0.01 (-0.22 to 0.21); P = 0.95 | -0.05 (-0.26 to 0.17); P = 0.68 | stable |
| UK Biobank White vs Chinese | Total grey matter (n = 310) | -0.57 (-0.75 to -0.40); P < 0.001 | -0.15 (-0.26 to -0.05); P = 0.005 | — | 0.08 (-0.14 to 0.30); P = 0.47 | sign changes |
| UK Biobank White vs Chinese | Subcortical grey matter (n = 310) | -0.23 (-0.42 to -0.05); P = 0.01 | 0.15 (0.02 to 0.29); P = 0.03 | — | 0.59 (0.39 to 0.80); P < 0.001 | sign changes |
| UK Biobank White vs Chinese | Hippocampal volume (n = 310) | -0.18 (-0.40 to 0.04); P = 0.10 | 0.09 (-0.11 to 0.30); P = 0.37 | — | 0.34 (0.13 to 0.56); P = 0.002 | sign changes |
| UK Biobank White vs Chinese | Putamen volume (n = 310) | -0.05 (-0.24 to 0.14); P = 0.59 | 0.18 (0.01 to 0.36); P = 0.04 | — | 0.55 (0.34 to 0.76); P < 0.001 | sign changes |
| UK Biobank White vs Chinese | Thalamic volume (n = 310) | -0.39 (-0.58 to -0.20); P < 0.001 | -0.04 (-0.20 to 0.11); P = 0.61 | — | 0.28 (0.07 to 0.49); P = 0.01 | sign changes |
| UK Biobank White vs Chinese | Accumbens volume (n = 310) | -0.23 (-0.45 to -0.01); P = 0.04 | -0.04 (-0.26 to 0.18); P = 0.72 | — | 0.03 (-0.19 to 0.24); P = 0.81 | sign changes |
| UK Biobank White vs Chinese | Amygdala volume (n = 310) | -0.52 (-0.74 to -0.31); P < 0.001 | -0.32 (-0.53 to -0.10); P = 0.004 | — | -0.21 (-0.44 to 0.03); P = 0.08 | significance changes |
| UK Biobank White vs Chinese | Cerebral white matter (n = 310) | -0.08 (-0.29 to 0.13); P = 0.47 | 0.02 (-0.20 to 0.24); P = 0.84 | — | 0.48 (0.28 to 0.67); P < 0.001 | sign changes |
| UK Biobank White vs Chinese | Basal-ganglia PVS count (n = 309) | -0.19 (-0.53 to 0.14); P = 0.26 | -0.17 (-0.52 to 0.19); P = 0.35 | — | — | stable |
| UK Biobank White vs Chinese | Centrum-semiovale PVS count (n = 309) | 0.08 (-0.81 to 0.98); P = 0.86 | 0.06 (-0.89 to 1.00); P = 0.90 | — | — | stable |
| UK Biobank White vs Chinese | Total PVS count (n = 309) | -0.12 (-0.44 to 0.20); P = 0.47 | -0.10 (-0.43 to 0.24); P = 0.57 | — | — | stable |
| UK Biobank White vs Chinese | Lacune count (n = 310) | -0.66 (-1.69 to 0.37); P = 0.21 | -0.68 (-1.78 to 0.41); P = 0.22 | — | — | stable |
| UK Biobank White vs Black | Whole-brain WMH (n = 358) | -0.16 (-0.35 to 0.03); P = 0.11 | -0.18 (-0.37 to 0.02); P = 0.07 | -0.13 (-0.32 to 0.06); P = 0.17 | -0.21 (-0.40 to -0.03); P = 0.02 | significance changes |
| UK Biobank White vs Black | Periventricular WMH (n = 358) | -0.12 (-0.32 to 0.07); P = 0.21 | -0.15 (-0.34 to 0.05); P = 0.14 | -0.09 (-0.28 to 0.09); P = 0.32 | -0.18 (-0.36 to 0.01); P = 0.06 | stable |
| UK Biobank White vs Black | Deep WMH (n = 358) | -0.20 (-0.39 to -0.00); P = 0.05 | -0.20 (-0.40 to -0.00); P = 0.05 | -0.18 (-0.37 to 0.02); P = 0.07 | -0.24 (-0.43 to -0.04); P = 0.02 | significance changes |
| UK Biobank White vs Black | Total grey matter (n = 358) | -0.72 (-0.88 to -0.56); P < 0.001 | -0.63 (-0.78 to -0.48); P < 0.001 | — | -0.12 (-0.33 to 0.08); P = 0.24 | significance changes |
| UK Biobank White vs Black | Subcortical grey matter (n = 358) | -0.22 (-0.40 to -0.04); P = 0.02 | -0.12 (-0.29 to 0.04); P = 0.14 | — | 0.51 (0.32 to 0.71); P < 0.001 | sign changes |
| UK Biobank White vs Black | Hippocampal volume (n = 358) | -0.25 (-0.45 to -0.05); P = 0.02 | -0.19 (-0.39 to 0.01); P = 0.06 | — | 0.22 (0.02 to 0.43); P = 0.03 | sign changes |
| UK Biobank White vs Black | Putamen volume (n = 358) | -0.47 (-0.65 to -0.30); P < 0.001 | -0.41 (-0.58 to -0.24); P < 0.001 | — | 0.04 (-0.16 to 0.25); P = 0.68 | sign changes |
| UK Biobank White vs Black | Thalamic volume (n = 358) | -0.05 (-0.23 to 0.13); P = 0.60 | 0.03 (-0.14 to 0.20); P = 0.74 | — | 0.63 (0.44 to 0.82); P < 0.001 | sign changes |
| UK Biobank White vs Black | Accumbens volume (n = 358) | -0.41 (-0.61 to -0.21); P < 0.001 | -0.35 (-0.54 to -0.16); P < 0.001 | — | -0.21 (-0.41 to -0.01); P = 0.04 | stable |
| UK Biobank White vs Black | Amygdala volume (n = 358) | -0.39 (-0.59 to -0.18); P < 0.001 | -0.37 (-0.58 to -0.16); P < 0.001 | — | -0.05 (-0.26 to 0.16); P = 0.62 | significance changes |
| UK Biobank White vs Black | Cerebral white matter (n = 358) | 0.42 (0.22 to 0.62); P < 0.001 | 0.45 (0.25 to 0.64); P < 0.001 | — | 0.70 (0.52 to 0.88); P < 0.001 | stable |
| UK Biobank White vs Black | Basal-ganglia PVS count (n = 358) | -0.26 (-0.57 to 0.05); P = 0.09 | -0.27 (-0.58 to 0.04); P = 0.08 | — | — | stable |
| UK Biobank White vs Black | Centrum-semiovale PVS count (n = 358) | -0.85 (-1.47 to -0.22); P = 0.008 | -0.82 (-1.45 to -0.18); P = 0.01 | — | — | stable |
| UK Biobank White vs Black | Total PVS count (n = 358) | -0.40 (-0.68 to -0.12); P = 0.005 | -0.41 (-0.69 to -0.13); P = 0.004 | — | — | stable |
| UK Biobank White vs Black | Lacune count (n = 358) | -0.59 (-1.54 to 0.36); P = 0.23 | -0.60 (-1.56 to 0.36); P = 0.22 | — | — | stable |
| UK Biobank Chinese vs South Asian | Whole-brain WMH (n = 311) | 0.14 (-0.07 to 0.35); P = 0.20 | 0.05 (-0.16 to 0.26); P = 0.65 | 0.16 (-0.07 to 0.38); P = 0.17 | 0.11 (-0.11 to 0.33); P = 0.33 | stable |
| UK Biobank Chinese vs South Asian | Periventricular WMH (n = 311) | 0.15 (-0.06 to 0.36); P = 0.17 | 0.06 (-0.15 to 0.26); P = 0.60 | 0.17 (-0.06 to 0.40); P = 0.14 | 0.12 (-0.10 to 0.34); P = 0.29 | stable |
| UK Biobank Chinese vs South Asian | Deep WMH (n = 310) | 0.07 (-0.15 to 0.29); P = 0.54 | 0.00 (-0.22 to 0.23); P = 0.97 | 0.07 (-0.15 to 0.30); P = 0.52 | 0.04 (-0.19 to 0.27); P = 0.72 | stable |
| UK Biobank Chinese vs South Asian | Total grey matter (n = 311) | -0.35 (-0.52 to -0.17); P < 0.001 | -0.10 (-0.20 to -0.00); P = 0.05 | — | 0.02 (-0.21 to 0.24); P = 0.88 | sign changes |
| UK Biobank Chinese vs South Asian | Subcortical grey matter (n = 311) | -0.51 (-0.69 to -0.32); P < 0.001 | -0.28 (-0.41 to -0.14); P < 0.001 | — | -0.21 (-0.43 to 0.02); P = 0.08 | significance changes |
| UK Biobank Chinese vs South Asian | Hippocampal volume (n = 311) | -0.24 (-0.44 to -0.03); P = 0.02 | -0.10 (-0.29 to 0.09); P = 0.32 | — | 0.06 (-0.17 to 0.29); P = 0.61 | sign changes |
| UK Biobank Chinese vs South Asian | Putamen volume (n = 311) | -0.43 (-0.63 to -0.23); P < 0.001 | -0.28 (-0.46 to -0.10); P = 0.003 | — | -0.18 (-0.40 to 0.05); P = 0.13 | significance changes |
| UK Biobank Chinese vs South Asian | Thalamic volume (n = 311) | -0.43 (-0.61 to -0.26); P < 0.001 | -0.23 (-0.36 to -0.10); P < 0.001 | — | -0.15 (-0.37 to 0.07); P = 0.19 | significance changes |
| UK Biobank Chinese vs South Asian | Accumbens volume (n = 311) | -0.13 (-0.34 to 0.08); P = 0.22 | -0.01 (-0.22 to 0.19); P = 0.89 | — | -0.01 (-0.24 to 0.22); P = 0.94 | stable |
| UK Biobank Chinese vs South Asian | Amygdala volume (n = 311) | 0.13 (-0.07 to 0.33); P = 0.19 | 0.23 (0.03 to 0.42); P = 0.03 | — | 0.35 (0.12 to 0.58); P = 0.004 | significance changes |
| UK Biobank Chinese vs South Asian | Cerebral white matter (n = 311) | 0.12 (-0.11 to 0.35); P = 0.30 | 0.18 (-0.05 to 0.41); P = 0.13 | — | 0.42 (0.21 to 0.63); P < 0.001 | significance changes |
| UK Biobank Chinese vs South Asian | Basal-ganglia PVS count (n = 310) | 0.23 (-0.09 to 0.55); P = 0.17 | 0.23 (-0.10 to 0.55); P = 0.18 | — | — | stable |
| UK Biobank Chinese vs South Asian | Centrum-semiovale PVS count (n = 310) | -0.66 (-1.39 to 0.08); P = 0.08 | -0.61 (-1.36 to 0.13); P = 0.11 | — | — | stable |
| UK Biobank Chinese vs South Asian | Total PVS count (n = 310) | 0.01 (-0.31 to 0.33); P = 0.95 | 0.02 (-0.30 to 0.35); P = 0.89 | — | — | stable |
| UK Biobank Chinese vs South Asian | Lacune count (n = 311) | 0.48 (-0.53 to 1.49); P = 0.35 | 0.42 (-0.61 to 1.45); P = 0.43 | — | — | stable |
| EDIS Chinese vs Indian | Whole-brain WMH (n = 552) | 0.22 (0.08 to 0.37); P = 0.002 | 0.05 (-0.10 to 0.20); P = 0.52 | 0.23 (0.07 to 0.39); P = 0.006 | 0.21 (0.05 to 0.38); P = 0.01 | significance changes |
| EDIS Chinese vs Indian | Total grey matter (n = 564) | -0.45 (-0.59 to -0.31); P < 0.001 | 0.09 (-0.02 to 0.20); P = 0.11 | — | 0.21 (0.04 to 0.38); P = 0.01 | sign changes |
| EDIS Chinese vs Indian | Hippocampal volume (n = 563) | -0.55 (-0.69 to -0.41); P < 0.001 | -0.35 (-0.50 to -0.21); P < 0.001 | — | 0.06 (-0.09 to 0.20); P = 0.46 | sign changes |
| EDIS Chinese vs Indian | Cerebral white matter (n = 564) | -0.54 (-0.68 to -0.40); P < 0.001 | -0.05 (-0.18 to 0.07); P = 0.39 | — | -0.10 (-0.27 to 0.07); P = 0.23 | significance changes |
| EDIS Chinese vs Malay | Whole-brain WMH (n = 563) | -0.10 (-0.23 to 0.03); P = 0.14 | -0.15 (-0.28 to -0.02); P = 0.02 | -0.12 (-0.28 to 0.03); P = 0.13 | -0.13 (-0.29 to 0.02); P = 0.10 | significance changes |
| EDIS Chinese vs Malay | Total grey matter (n = 570) | -0.25 (-0.39 to -0.12); P < 0.001 | -0.08 (-0.18 to 0.01); P = 0.08 | — | -0.14 (-0.31 to 0.02); P = 0.09 | significance changes |
| EDIS Chinese vs Malay | Hippocampal volume (n = 583) | -0.34 (-0.47 to -0.20); P < 0.001 | -0.26 (-0.39 to -0.13); P < 0.001 | — | -0.06 (-0.21 to 0.09); P = 0.45 | significance changes |
| EDIS Chinese vs Malay | Cerebral white matter (n = 570) | -0.05 (-0.20 to 0.09); P = 0.46 | 0.11 (0.01 to 0.22); P = 0.03 | — | 0.12 (-0.04 to 0.28); P = 0.15 | sign changes |

Sensitivity analysis (not prespecified; unadjusted P values). Each contrast is estimated on identical participants (non-missing outcome, native counterpart, intracranial volume, age, sex and years of education) with age, sex and years of education as covariates. H1 includes age, sex, and education; H2 additionally includes eTIV. Both use the printed within-cohort standardised outcome; H3 is log(WMH volume / total cerebral white-matter volume) and H4 the native outcome divided by intracranial volume (log ratio for WMH), each standardised within cohort on the same participants; count outcomes carry H1 and H2 only, as log rate ratios. Sign convention: for WMH and counts, comparator minus second-named group (positive = second-named group has less injury); for volumes, second-named group minus comparator (positive = more volume). 'Sign changes' or 'significance changes' means that at least one of H1–H4 differs from the others in sign or in whether P < 0.05; for the volume contrasts this arises mainly under H4, which uses a ratio rather than covariate adjustment. H2 is the principal head-size-adjusted sensitivity specification; ratio dependence does not itself establish overcorrection. Mean intracranial volume: UK Biobank White 1543 mL, South Asian 1414, Chinese 1465, Black 1483; EDIS Chinese 1094, Indian 1022, Malay 1057.

#### eTable 25. Continuous Vascular Exposures and Brain Outcomes: Secondary Analysis on the Measured Scale (Per 10 mm Hg and Per 5 kg/m²)

| **Exposure** | **Outcome** | **Stratum (k)** | **Estimate (95% CI)** | **P** | **q** |
| --- | --- | --- | --- | --- | --- |
| Systolic pressure, per 10 mm Hg | BG-PVS >= 1 (logistic) | binary (logistic) (k=7) | 1.00 (0.97 to 1.05); age-eq 0.5 y | 0.81 | 0.885 |
| Systolic pressure, per 10 mm Hg | CSO-PVS >= 1 (logistic) | binary (logistic) (k=7) | 1.02 (0.98 to 1.06); age-eq 1.7 y | 0.35 | 0.664 |
| Systolic pressure, per 10 mm Hg | Lacune >= 1 (logistic) | binary (logistic) (k=7) | 1.03 (0.96 to 1.10); age-eq 0.4 y | 0.42 | 0.664 |
| Systolic pressure, per 10 mm Hg | Basal-ganglia PVS count | count (negative binomial; k = 7) | 1.00 (0.98 to 1.03); age-eq 0.2 y | 0.74 | 0.849 |
| Systolic pressure, per 10 mm Hg | Centrum-semiovale PVS count | count (negative binomial; k = 7) | 1.04 (0.99 to 1.08); age-eq 1.9 y | 0.09 | 0.280 |
| Systolic pressure, per 10 mm Hg | Lacune count | count (negative binomial; k = 6) | 1.04 (0.97 to 1.13); age-eq 0.5 y | 0.28 | 0.478 |
| Systolic pressure, per 10 mm Hg | Total PVS count | count (negative binomial; k = 7) | 1.01 (0.99 to 1.03); age-eq 0.5 y | 0.34 | 0.504 |
| Systolic pressure, per 10 mm Hg | Cortical thickness | FreeSurfer stratum (k=9) | -0.002 (-0.023 to 0.020); age-eq 0.0 y | 0.89 | 0.889 |
| Systolic pressure, per 10 mm Hg | Total grey matter | FreeSurfer stratum (k=9) | -0.011 (-0.025 to 0.004); age-eq 0.3 y | 0.14 | 0.770 |
| Systolic pressure, per 10 mm Hg | Accumbens volume | FreeSurfer stratum (k=9) | -0.028 (-0.046 to -0.010); age-eq 0.5 y | 0.002 | 0.024 |
| Systolic pressure, per 10 mm Hg | Amygdala volume | FreeSurfer stratum (k=9) | 0.000 (-0.024 to 0.024); age-eq 0.0 y | >0.99 | 0.997 |
| Systolic pressure, per 10 mm Hg | Caudate volume | FreeSurfer stratum (k=9) | 0.011 (-0.008 to 0.030); age-eq -2.2 y | 0.24 | 0.582 |
| Systolic pressure, per 10 mm Hg | Hippocampal volume | FreeSurfer stratum (k=9) | -0.011 (-0.034 to 0.013); age-eq 0.2 y | 0.36 | 0.611 |
| Systolic pressure, per 10 mm Hg | Pallidum volume | FreeSurfer stratum (k=9) | 0.002 (-0.022 to 0.026); age-eq -0.1 y | 0.87 | 0.947 |
| Systolic pressure, per 10 mm Hg | Putamen volume | FreeSurfer stratum (k=9) | 0.012 (-0.011 to 0.034); age-eq -0.4 y | 0.31 | 0.582 |
| Systolic pressure, per 10 mm Hg | Subcortical grey matter | FreeSurfer stratum (k=9) | 0.002 (-0.019 to 0.023); age-eq -0.0 y | 0.83 | 0.947 |
| Systolic pressure, per 10 mm Hg | Thalamic volume | FreeSurfer stratum (k=9) | -0.011 (-0.031 to 0.010); age-eq 0.2 y | 0.30 | 0.582 |
| Systolic pressure, per 10 mm Hg | Deep WMH | UBO stratum (k=7) | 0.041 (0.024 to 0.058); age-eq 1.0 y | <0.001 | <0.001 |
| Systolic pressure, per 10 mm Hg | Periventricular WMH | UBO stratum (k=7) | 0.050 (0.033 to 0.066); age-eq 1.0 y | <0.001 | <0.001 |
| Systolic pressure, per 10 mm Hg | Whole-brain WMH | UBO stratum (k=7) | 0.051 (0.034 to 0.067); age-eq 1.0 y | <0.001 | <0.001 |
| Diastolic pressure, per 10 mm Hg | BG-PVS >= 1 (logistic) | binary (logistic) (k=7) | 1.05 (0.98 to 1.12); age-eq 4.8 y | 0.15 | 0.455 |
| Diastolic pressure, per 10 mm Hg | CSO-PVS >= 1 (logistic) | binary (logistic) (k=7) | 1.07 (0.99 to 1.15); age-eq 5.7 y | 0.09 | 0.384 |
| Diastolic pressure, per 10 mm Hg | Lacune >= 1 (logistic) | binary (logistic) (k=7) | 0.99 (0.87 to 1.12); age-eq -0.1 y | 0.89 | 0.885 |
| Diastolic pressure, per 10 mm Hg | Basal-ganglia PVS count | count (negative binomial; k = 7) | 1.04 (1.00 to 1.09); age-eq 1.9 y | 0.05 | 0.181 |
| Diastolic pressure, per 10 mm Hg | Centrum-semiovale PVS count | count (negative binomial; k = 7) | 1.12 (1.04 to 1.20); age-eq 6.1 y | 0.004 | 0.034 |
| Diastolic pressure, per 10 mm Hg | Lacune count | count (negative binomial; k = 6) | 0.96 (0.82 to 1.11); age-eq -0.6 y | 0.56 | 0.746 |
| Diastolic pressure, per 10 mm Hg | Total PVS count | count (negative binomial; k = 7) | 1.06 (1.02 to 1.10); age-eq 2.6 y | 0.006 | 0.034 |
| Diastolic pressure, per 10 mm Hg | Cortical thickness | FreeSurfer stratum (k=9) | 0.013 (-0.016 to 0.042); age-eq -0.3 y | 0.37 | 0.770 |
| Diastolic pressure, per 10 mm Hg | Total grey matter | FreeSurfer stratum (k=9) | -0.006 (-0.025 to 0.013); age-eq 0.2 y | 0.51 | 0.770 |
| Diastolic pressure, per 10 mm Hg | Accumbens volume | FreeSurfer stratum (k=9) | -0.025 (-0.053 to 0.004); age-eq 0.5 y | 0.09 | 0.386 |
| Diastolic pressure, per 10 mm Hg | Amygdala volume | FreeSurfer stratum (k=9) | -0.001 (-0.034 to 0.032); age-eq 0.0 y | 0.95 | 0.995 |
| Diastolic pressure, per 10 mm Hg | Caudate volume | FreeSurfer stratum (k=9) | 0.041 (0.001 to 0.081); age-eq -7.9 y | 0.04 | 0.257 |
| Diastolic pressure, per 10 mm Hg | Hippocampal volume | FreeSurfer stratum (k=9) | -0.003 (-0.038 to 0.031); age-eq 0.1 y | 0.85 | 0.947 |
| Diastolic pressure, per 10 mm Hg | Pallidum volume | FreeSurfer stratum (k=9) | 0.021 (-0.020 to 0.062); age-eq -1.6 y | 0.32 | 0.582 |
| Diastolic pressure, per 10 mm Hg | Putamen volume | FreeSurfer stratum (k=9) | 0.033 (-0.009 to 0.075); age-eq -1.1 y | 0.13 | 0.440 |
| Diastolic pressure, per 10 mm Hg | Subcortical grey matter | FreeSurfer stratum (k=9) | 0.029 (-0.005 to 0.064); age-eq -0.7 y | 0.10 | 0.386 |
| Diastolic pressure, per 10 mm Hg | Thalamic volume | FreeSurfer stratum (k=9) | 0.014 (-0.017 to 0.045); age-eq -0.3 y | 0.38 | 0.611 |
| Diastolic pressure, per 10 mm Hg | Deep WMH | UBO stratum (k=7) | 0.053 (0.023 to 0.084); age-eq 1.4 y | <0.001 | 0.001 |
| Diastolic pressure, per 10 mm Hg | Periventricular WMH | UBO stratum (k=7) | 0.065 (0.034 to 0.096); age-eq 1.3 y | <0.001 | <0.001 |
| Diastolic pressure, per 10 mm Hg | Whole-brain WMH | UBO stratum (k=7) | 0.067 (0.036 to 0.099); age-eq 1.4 y | <0.001 | <0.001 |
| BMI, per 5 kg/m² | BG-PVS >= 1 (logistic) | binary (logistic) (k=6) | 0.83 (0.71 to 0.98) | 0.03 | 0.252 |
| BMI, per 5 kg/m² | CSO-PVS >= 1 (logistic) | binary (logistic) (k=6) | 0.96 (0.86 to 1.08) | 0.52 | 0.664 |
| BMI, per 5 kg/m² | Lacune >= 1 (logistic) | binary (logistic) (k=6) | 0.92 (0.74 to 1.14) | 0.45 | 0.664 |
| BMI, per 5 kg/m² | Basal-ganglia PVS count | count (negative binomial; k = 6) | 0.93 (0.85 to 1.02) | 0.15 | 0.353 |
| BMI, per 5 kg/m² | Centrum-semiovale PVS count | count (negative binomial; k = 6) | 0.98 (0.84 to 1.14) | 0.78 | 0.849 |
| BMI, per 5 kg/m² | Lacune count | count (negative binomial; k = 5) | 0.99 (0.74 to 1.33) | 0.94 | 0.943 |
| BMI, per 5 kg/m² | Total PVS count | count (negative binomial; k = 6) | 0.96 (0.91 to 1.02) | 0.21 | 0.416 |
| BMI, per 5 kg/m² | Cortical thickness | FreeSurfer stratum (k=9) | -0.008 (-0.049 to 0.032) | 0.68 | 0.817 |
| BMI, per 5 kg/m² | Total grey matter | FreeSurfer stratum (k=9) | -0.014 (-0.048 to 0.020) | 0.42 | 0.770 |
| BMI, per 5 kg/m² | Accumbens volume | FreeSurfer stratum (k=9) | -0.063 (-0.119 to -0.006) | 0.03 | 0.246 |
| BMI, per 5 kg/m² | Amygdala volume | FreeSurfer stratum (k=9) | 0.074 (0.037 to 0.110) | <0.001 | 0.002 |
| BMI, per 5 kg/m² | Caudate volume | FreeSurfer stratum (k=9) | -0.018 (-0.069 to 0.033) | 0.49 | 0.698 |
| BMI, per 5 kg/m² | Hippocampal volume | FreeSurfer stratum (k=9) | 0.021 (-0.029 to 0.071) | 0.41 | 0.614 |
| BMI, per 5 kg/m² | Pallidum volume | FreeSurfer stratum (k=9) | 0.010 (-0.032 to 0.053) | 0.63 | 0.841 |
| BMI, per 5 kg/m² | Putamen volume | FreeSurfer stratum (k=9) | -0.008 (-0.066 to 0.051) | 0.80 | 0.947 |
| BMI, per 5 kg/m² | Subcortical grey matter | FreeSurfer stratum (k=9) | 0.019 (-0.014 to 0.053) | 0.26 | 0.582 |
| BMI, per 5 kg/m² | Thalamic volume | FreeSurfer stratum (k=9) | 0.023 (-0.015 to 0.061) | 0.23 | 0.582 |
| BMI, per 5 kg/m² | Deep WMH | UBO stratum (k=6) | 0.073 (−0.011 to 0.157) | 0.09 | 0.097 |
| BMI, per 5 kg/m² | Periventricular WMH | UBO stratum (k=6) | 0.074 (0.002 to 0.146) | 0.04 | 0.055 |
| BMI, per 5 kg/m² | Whole-brain WMH | UBO stratum (k=6) | 0.071 (−0.013 to 0.154) | 0.10 | 0.097 |
| Age, per year (descriptive) | BG-PVS >= 1 (logistic) | binary (logistic) (k=8) | 1.01 (0.99 to 1.03) | 0.27 | descriptive |
| Age, per year (descriptive) | CSO-PVS >= 1 (logistic) | binary (logistic) (k=8) | 1.01 (0.99 to 1.04) | 0.37 | descriptive |
| Age, per year (descriptive) | Lacune >= 1 (logistic) | binary (logistic) (k=9) | 1.07 (1.03 to 1.10) | <0.001 | descriptive |
| Age, per year (descriptive) | Basal-ganglia PVS count | count (negative binomial; k = 8) | 1.02 (1.00 to 1.04) | 0.03 | descriptive |
| Age, per year (descriptive) | Centrum-semiovale PVS count | count (negative binomial; k = 8) | 1.02 (0.99 to 1.05) | 0.18 | descriptive |
| Age, per year (descriptive) | Lacune count | count (negative binomial; k = 8) | 1.08 (1.06 to 1.10) | <0.001 | descriptive |
| Age, per year (descriptive) | Total PVS count | count (negative binomial; k = 8) | 1.02 (1.00 to 1.05) | 0.04 | descriptive |
| Age, per year (descriptive) | Cortical thickness | FreeSurfer stratum (k=11) | -0.043 (-0.069 to -0.017) | 0.001 | descriptive |
| Age, per year (descriptive) | Total grey matter | BIOCIS only (k=1) | -0.030 (-0.036 to -0.025) | <0.001 | descriptive |
| Age, per year (descriptive) | Total grey matter | FreeSurfer stratum (k=12) | -0.042 (-0.060 to -0.024) | <0.001 | descriptive |
| Age, per year (descriptive) | Accumbens volume | FreeSurfer stratum (k=11) | -0.052 (-0.066 to -0.037) | <0.001 | descriptive |
| Age, per year (descriptive) | Amygdala volume | FreeSurfer stratum (k=11) | -0.049 (-0.070 to -0.028) | <0.001 | descriptive |
| Age, per year (descriptive) | Caudate volume | FreeSurfer stratum (k=11) | -0.005 (-0.016 to 0.005) | 0.34 | descriptive |
| Age, per year (descriptive) | Hippocampal volume | FreeSurfer stratum (k=12) | -0.065 (-0.079 to -0.051) | <0.001 | descriptive |
| Age, per year (descriptive) | Pallidum volume | FreeSurfer stratum (k=11) | -0.014 (-0.022 to -0.005) | 0.002 | descriptive |
| Age, per year (descriptive) | Putamen volume | FreeSurfer stratum (k=11) | -0.030 (-0.040 to -0.021) | <0.001 | descriptive |
| Age, per year (descriptive) | Subcortical grey matter | FreeSurfer stratum (k=11) | -0.045 (-0.056 to -0.034) | <0.001 | descriptive |
| Age, per year (descriptive) | Thalamic volume | FreeSurfer stratum (k=11) | -0.044 (-0.049 to -0.038) | <0.001 | descriptive |
| Age, per year (descriptive) | Deep WMH | UBO stratum (k=8) | 0.039 (0.021 to 0.058) | <0.001 | descriptive |
| Age, per year (descriptive) | Periventricular WMH | UBO stratum (k=8) | 0.049 (0.033 to 0.065) | <0.001 | descriptive |
| Age, per year (descriptive) | Whole-brain WMH | BIOCIS only (k=1) | 0.048 (0.037 to 0.058) | <0.001 | descriptive |
| Age, per year (descriptive) | Whole-brain WMH | UBO stratum (k=8) | 0.050 (0.032 to 0.068) | <0.001 | descriptive |
| Age, per year (descriptive) | Whole-brain WMH | EDIS only (k=1) | 0.014 (0.004 to 0.024) | 0.008 | descriptive |

Secondary analysis: the primary cohort-specific models (age, sex, years of education; estimated total intracranial volume for volumes and WMH) with the binary hypertension and diabetes flags replaced by systolic and diastolic pressure (per 10 mm Hg; 8 cohorts with measured pressure) and body mass index (per 5 kg/m²; 9 cohorts), pooled by restricted-maximum-likelihood random effects; k = contributing cohorts. Continuous outcomes are in cohort-referent SD; count and binary outcomes are rate and odds ratios. *q* = Benjamini–Hochberg false discovery rate within the same outcome families as the primary analysis over the three vascular exposures (60 tests); single-cohort strata (BIOCIS; EDIS) are shown but are not in the family; UK Biobank's UBO Detector WMH is pooled within the UBO stratum, as in the primary models. Age per year is the same model with age as the exposure (it leaves the covariate set) and is descriptive; age-eq = the pressure slope divided by the age slope for the same outcome and stratum, in years.

#### eTable 26. Group-Specific Slopes for the 6 Central Hypertension/Diabetes Associations

| **Risk factor** | **Outcome** | **Group** | **Slope** | **95% CI** | **N** | **Omnibus P interaction** |
| --- | --- | --- | --- | --- | --- | --- |
| Hypertension | WMH | White | 0.250 | 0.157 to 0.344 | 1776 | 0.77 |
| Hypertension | WMH | East Asian | 0.205 | 0.109 to 0.301 | 1811 | 0.77 |
| Hypertension | WMH | South Asian | 0.227 | 0.040 to 0.414 | 477 | 0.77 |
| Hypertension | Global cognitive composite | White | −0.095 | −0.164 to −0.026 | 4132 | 0.22 |
| Hypertension | Global cognitive composite | East Asian | −0.254 | −0.382 to −0.126 | 1361 | 0.22 |
| Hypertension | Global cognitive composite | South Asian | −0.147 | −0.368 to 0.074 | 454 | 0.22 |
| Hypertension | Processing speed | White | −0.105 | −0.174 to −0.036 | 4312 | 0.10 |
| Hypertension | Processing speed | East Asian | −0.205 | −0.305 to −0.106 | 2218 | 0.10 |
| Hypertension | Processing speed | South Asian | −0.328 | −0.551 to −0.104 | 460 | 0.10 |
| Diabetes | WMH | White | 0.263 | 0.106 to 0.419 | 1774 | 0.41 |
| Diabetes | WMH | East Asian | 0.126 | 0.017 to 0.234 | 1811 | 0.41 |
| Diabetes | WMH | South Asian | 0.198 | 0.019 to 0.376 | 477 | 0.41 |
| Diabetes | Global cognitive composite | White | −0.300 | −0.414 to −0.186 | 4454 | 0.90 |
| Diabetes | Global cognitive composite | East Asian | −0.263 | −0.412 to −0.114 | 1359 | 0.90 |
| Diabetes | Global cognitive composite | South Asian | −0.231 | −0.436 to −0.026 | 454 | 0.90 |
| Diabetes | Processing speed | White | −0.300 | −0.413 to −0.188 | 4635 | 0.93 |
| Diabetes | Processing speed | East Asian | −0.231 | −0.345 to −0.116 | 2216 | 0.93 |
| Diabetes | Processing speed | South Asian | −0.234 | −0.441 to −0.026 | 460 | 0.93 |

#### eTable 27. Within-Cohort Socioeconomic Sensitivity Analyses

| **Cohort** | **Socioeconomic measure** | **Outcome** | **Contrast** | **Base estimate** | **+ SES estimate** | **Change (%)** | **Base P** | **+ SES P** |
| --- | --- | --- | --- | --- | --- | --- | --- | --- |
| UK Biobank | Household income band | Processing speed | East Asian vs South Asian | 0.595 | 0.652 | +0.058 (+10%) | <0.001 | <0.001 |
| UK Biobank | Household income band | Processing speed | White vs East Asian | 0.220 | 0.203 | -0.017 (-8%) | 0.09 | 0.14 |
| UK Biobank | Household income band | Processing speed | White vs South Asian | 0.815 | 0.856 | +0.041 (+5%) | <0.001 | <0.001 |
| UK Biobank | Household income band | Hippocampal volume | East Asian vs South Asian | 0.274 | 0.300 | +0.026 (+10%) | 0.01 | 0.01 |
| UK Biobank | Household income band | Hippocampal volume | White vs East Asian | 0.111 | 0.147 | +0.036 (+33%) | 0.31 | 0.21 |
| UK Biobank | Household income band | Hippocampal volume | White vs South Asian | 0.384 | 0.447 | +0.063 (+16%) | <0.001 | <0.001 |
| UK Biobank | Household income band | Total grey matter | East Asian vs South Asian | 0.389 | 0.414 | +0.025 (+6%) | <0.001 | <0.001 |
| UK Biobank | Household income band | Total grey matter | White vs East Asian | 0.518 | 0.518 | -0.000 (-0%) | <0.001 | <0.001 |
| UK Biobank | Household income band | Total grey matter | White vs South Asian | 0.907 | 0.932 | +0.025 (+3%) | <0.001 | <0.001 |
| UK Biobank | Household income band | Periventricular WMH | East Asian vs South Asian | 0.180 | 0.194 | +0.013 (+7%) | 0.09 | 0.09 |
| UK Biobank | Household income band | Periventricular WMH | White vs East Asian | 0.096 | 0.084 | -0.011 (-12%) | 0.37 | 0.46 |
| UK Biobank | Household income band | Periventricular WMH | White vs South Asian | 0.276 | 0.278 | +0.002 (+1%) | 0.004 | 0.009 |
| UK Biobank | Household income band | Whole-brain WMH | East Asian vs South Asian | 0.160 | 0.177 | +0.017 (+11%) | 0.13 | 0.13 |
| UK Biobank | Household income band | Whole-brain WMH | White vs East Asian | 0.064 | 0.058 | -0.006 (-9%) | 0.55 | 0.61 |
| UK Biobank | Household income band | Whole-brain WMH | White vs South Asian | 0.224 | 0.235 | +0.011 (+5%) | 0.02 | 0.03 |
| UK Biobank | Household income band | Putamen volume | East Asian vs South Asian | 0.472 | 0.505 | +0.033 (+7%) | <0.001 | <0.001 |
| UK Biobank | Household income band | Putamen volume | White vs East Asian | 0.008 | 0.029 | +0.022 (+278%) | 0.94 | 0.78 |
| UK Biobank | Household income band | Putamen volume | White vs South Asian | 0.480 | 0.534 | +0.055 (+11%) | <0.001 | <0.001 |
| UK Biobank | Household income band | Thalamic volume | East Asian vs South Asian | 0.467 | 0.466 | -0.001 (-0%) | <0.001 | <0.001 |
| UK Biobank | Household income band | Thalamic volume | White vs East Asian | 0.346 | 0.379 | +0.033 (+10%) | <0.001 | <0.001 |
| UK Biobank | Household income band | Thalamic volume | White vs South Asian | 0.813 | 0.845 | +0.032 (+4%) | <0.001 | <0.001 |
| UK Biobank | Household income band | Accumbens volume | East Asian vs South Asian | 0.115 | 0.143 | +0.029 (+25%) | 0.28 | 0.22 |
| UK Biobank | Household income band | Accumbens volume | White vs East Asian | 0.200 | 0.212 | +0.013 (+6%) | 0.06 | 0.06 |
| UK Biobank | Household income band | Accumbens volume | White vs South Asian | 0.314 | 0.356 | +0.041 (+13%) | 0.001 | <0.001 |
| UK Biobank | Household income band | Subcortical grey matter | East Asian vs South Asian | 0.538 | 0.534 | -0.004 (-1%) | <0.001 | <0.001 |
| UK Biobank | Household income band | Subcortical grey matter | White vs East Asian | 0.180 | 0.214 | +0.034 (+19%) | 0.07 | 0.04 |
| UK Biobank | Household income band | Subcortical grey matter | White vs South Asian | 0.718 | 0.748 | +0.030 (+4%) | <0.001 | <0.001 |
| EDIS | Education, years | Global cognition (3-domain composite) | East Asian vs South Asian | 0.198 | 0.427 | +0.229 (+116%) | 0.02 | <0.001 |
| EDIS | Education, years | Global cognition (3-domain composite) | East Asian vs Southeast Asian | 0.684 | 0.566 | -0.119 (-17%) | <0.001 | <0.001 |
| EDIS | Education, years | Global cognition (3-domain composite) | South Asian vs Southeast Asian | 0.486 | 0.139 | -0.348 (-72%) | <0.001 | 0.08 |
| EDIS | Education, years | Processing speed | East Asian vs South Asian | 0.165 | 0.497 | +0.332 (+201%) | 0.09 | <0.001 |
| EDIS | Education, years | Processing speed | East Asian vs Southeast Asian | 0.665 | 0.491 | -0.174 (-26%) | <0.001 | <0.001 |
| EDIS | Education, years | Processing speed | South Asian vs Southeast Asian | 0.500 | -0.005 | -0.505 (-101%) | <0.001 | 0.95 |
| EDIS | Education, years | Hippocampal volume | East Asian vs South Asian | 0.510 | 0.556 | +0.046 (+9%) | <0.001 | <0.001 |
| EDIS | Education, years | Hippocampal volume | East Asian vs Southeast Asian | 0.352 | 0.326 | -0.026 (-7%) | <0.001 | <0.001 |
| EDIS | Education, years | Hippocampal volume | South Asian vs Southeast Asian | -0.158 | -0.230 | -0.071 (+45%) | 0.02 | 0.002 |
| EDIS | Education, years | Total grey matter | East Asian vs South Asian | 0.406 | 0.461 | +0.055 (+14%) | <0.001 | <0.001 |
| EDIS | Education, years | Total grey matter | East Asian vs Southeast Asian | 0.295 | 0.273 | -0.022 (-8%) | <0.001 | <0.001 |
| EDIS | Education, years | Total grey matter | South Asian vs Southeast Asian | -0.110 | -0.188 | -0.077 (+70%) | 0.14 | 0.02 |
| EDIS | Education, years | Whole-brain WMH | East Asian vs South Asian | 0.340 | 0.315 | -0.025 (-7%) | <0.001 | <0.001 |
| EDIS | Education, years | Whole-brain WMH | East Asian vs Southeast Asian | -0.096 | -0.085 | +0.011 (-12%) | 0.23 | 0.29 |
| EDIS | Education, years | Whole-brain WMH | South Asian vs Southeast Asian | -0.436 | -0.400 | +0.036 (-8%) | <0.001 | <0.001 |

Estimated from the age- and sex-adjusted within-cohort group models in UK Biobank and EDIS; the four subcortical structures are included. Socioeconomic adjustment changed the two principal South Asian whole-brain WMH contrasts by +5% (UK Biobank) and −7% (EDIS); 10 of the 42 other contrasts changed by more than 20%, none involving the principal contrasts. No study-wide socioeconomic variable exists. Household income band (UK Biobank data field 738, five ordinal bands; available for 588 of the 674 UK Biobank participants in the four groups, and for 585 of the 669 participants in the whole-brain WMH model) and years of education (EDIS) were the only individual socioeconomic measures available; no cohort contributing to these contrasts recorded an income, occupation, housing, or employment measure (the socioeconomic measures of seven further cohorts, each almost entirely of one ethnoracial group, do not reach UK Biobank or EDIS; they entered only the pooled-association sensitivity models, which are not reported here; eMethods 7). EDIS has no periventricular WMH and no subcortical segmentation, so those rows are not estimable. Change is the + SES estimate minus the base estimate, with the change in magnitude as a percentage of the base estimate in parentheses (positive, adjustment enlarged the contrast; negative, it attenuated it). Ten of 42 rows change by more than 20%: three UK Biobank contrasts that were null at baseline, five EDIS cognitive rows, and two EDIS South Asian vs Southeast Asian volume contrasts that enlarged; the two principal South Asian WMH contrasts change by +5% (UK Biobank, White vs South Asian) and -7% (EDIS, East Asian vs South Asian). The EDIS cognitive rows must not be read as socioeconomic adjustment: the harmonised cognitive scores are constructed by regression on age, sex and education and are re-centred at a common education level, so adding education as a covariate conditions on a term already inside the outcome. These analyses do not remove socioeconomic confounding; they indicate only that the measures available within these two cohorts did not account for the observed differences.

#### eTable 28. Education-Stratified Whole-Brain WMH Contrasts Within UK Biobank and EDIS

| **Cohort** | **Contrast** | **Education stratum** | **n** | **n (South Asian)** | **Estimate, SD (95% CI)** | **P** |
| --- | --- | --- | --- | --- | --- | --- |
| UK Biobank | White minus South Asian | 12 years or fewer | 100 | 44 | 0.252 (-0.099 to 0.602) | 0.16 |
| UK Biobank | White minus South Asian | 13 to 16 years | 72 | 28 | 0.376 (-0.034 to 0.787) | 0.07 |
| UK Biobank | White minus South Asian | 17 years or more | 179 | 102 | 0.142 (-0.127 to 0.412) | 0.30 |
| UK Biobank | White minus South Asian | Group-by-stratum interaction (F test, 2 df) | 351 |  |  | 0.60 |
| EDIS | Chinese minus Indian (East Asian minus South Asian) | 0 to 4 years | 182 | 52 | 0.616 (0.303 to 0.929) | <0.001 |
| EDIS | Chinese minus Indian (East Asian minus South Asian) | 5 to 8 years | 187 | 110 | 0.255 (-0.006 to 0.516) | 0.06 |
| EDIS | Chinese minus Indian (East Asian minus South Asian) | 9 years or more | 195 | 118 | 0.141 (-0.152 to 0.434) | 0.34 |
| EDIS | Chinese minus Indian (East Asian minus South Asian) | Group-by-stratum interaction (F test, 2 df) | 564 |  |  | 0.11 |

Age- and sex-adjusted contrasts of whole-brain WMH (within-cohort SD units, higher = more WMH) fitted separately within strata of years of education. n is the participants in the stratum model and n (South Asian) the South Asian (UK Biobank) or Indian (EDIS) participants among them. UK Biobank strata follow the qualification-based education coding (12 years or fewer, 13 to 16, 17 or more); EDIS strata are the tertile cut-points of that cohort's compressed education distribution (0 to 4, 5 to 8, 9 or more years). The unstratified two-group models reproduce the all-group base contrasts of eTable 27 to within 0.002 SD (UK Biobank 0.223 vs 0.224; EDIS 0.342 vs 0.340). The interaction row is the F test of the group-by-stratum term. In neither cohort is the South Asian deficit concentrated in the most educated stratum: in UK Biobank the estimates show no monotone gradient, and in EDIS the contrast is largest in the least educated stratum.

#### eTable 29. Participant-Level Socioeconomic Measures by Cohort

| **Cohort** | **Measure** | **Categories (n)** | **Available, n/N** | **Source** | **Entered as** |
| --- | --- | --- | --- | --- | --- |
| UK Biobank | Household income band (GBP per year) | Less than 18,000 106; 18,000 to 30,999 167; 31,000 to 51,999 216; 52,000 to 100,000 182; Greater than 100,000 54 | 725 of 817 | UK Biobank data field 738, imaging visit | 5 categories; percentile rank in sensitivity |
| Gothenburg H70 | Able to make ends meet on household income | 1 (great hardship) 39; 2 121; 3 141; 4 361; 5 236; 6 (very easily) 220 | 1118 of 1196 | COSMIC socioeconomic dataset | 6 categories; percentile rank in sensitivity |
| Gothenburg H70 | SEI social group | I (white-collar or self-employed) 48; II (lower white-collar) 754; III (blue-collar) 302 | 1104 of 1196 | COSMIC socioeconomic dataset | 3 categories |
| TIGER | Household income band (baseline) | band 1 102; band 2 141; band 3 78; band 4 247 | 568 of 605 | COSMIC socioeconomic dataset | 4 categories; percentile rank in sensitivity |
| TIGER | Occupational complexity (baseline) | lower 324; higher 281 | 605 of 605 | COSMIC socioeconomic dataset | 2 categories |
| CLAS | Pre-retirement occupation | civil servant 105; leading position 693; civil servant non-leading 1172; professional/technical 391; industrial worker 19; farmer 86; commercial service 168; company clerical 24; housewife 69; unemployed 4; other 184 | 2915 of 3246 | CLAS clinical dataset; COSMIC socioeconomic coding | 12 categories |
| MAS | Main occupation, coded (wave 1) | Manager Admin 148; Professional 291; Assoc professional 52; Tradesperson 58; Advanced Clerical Service 110; Intermediate Clerical Sales Service 178; Intermediate Prod Transport 17; Elementary Clerical, Sales, Service 63; Labourers and related 7; Home duties 58; other 32 | 1014 of 1037 | MAS wave-1 demographics | 11 categories |
| MYNAH | Total family income group (INR per month) | <10000 218; 10000-20000 201; 20000-30000 128; 30000-40000 50; 40000-50000 40; >50000 83 | 720 of 721 | MYNAH clinical dataset | 6 categories; percentile rank in sensitivity |
| MYNAH | Highest job status | manager/ administrator 46; professional 111; associate professional 15; clerical worker 27; shop keeper 134; skilled labourer 52; semi skilled 120; labourer 206; agricultural worker 9 | 720 of 721 | MYNAH clinical dataset | 9 categories |
| RISK | Income category | CSSA 32; Less than $3000 55; More than $3000 795 | 882 of 911 | CU-RISK clinical dataset | 3 categories; percentile rank in sensitivity |
| KLOSCAD | Household income, all household members (USD per month) | Category-count ranges across specifications: > 4200 28 to 44; 2500–4200 47 to 92; 1700–2500 48 to 89; 800–1700 66 to 91; < 800 35 to 94; none 0 to 6 | 317/318 (map1); range 314–318 | COSMIC socioeconomic dataset; linkage confirmed | 6 categories; percentile rank in sensitivity |
| KLOSCAD | Economic disadvantage (medical aid) | Category-count ranges across specifications: not disadvantaged 306 to 317; disadvantaged 1 to 8 | 314/318 (map1); range 314–318 | COSMIC socioeconomic dataset; linkage confirmed | 2 categories |
| KLOSCAD | Medical-benefit type (source codes; 2 and 3 = medical care, low SES) | Category-count ranges across specifications: 0 1 to 11; 1 298 to 316; 2 1 to 8; 3 0 to 1 | 317/318 (map1); range 317–318 | COSMIC socioeconomic dataset; linkage confirmed | low SES (codes 2 and 3) vs other |
| KLOSCAD | Lifetime occupation, ISCO major group | Category-count ranges across specifications: major group 0 5 to 9; 1 0 to 1; 2 1 to 2; 3 0 to 3; 4 48 to 67; 5 28 to 50; 6 0 to 1; 7 0 to 1; 9 0 to 1 | 114/318 (map1); range 107–119 | COSMIC socioeconomic dataset; linkage confirmed | ISCO major groups as categories |

Descriptive socioeconomic coverage. For KLOSCAD (318 participants), reference-specification availability is 317 for household income, 314 for economic disadvantage, 317 for medical-benefit type, and 114 for occupation. Category-count ranges describe the five alternative linkage specifications. Other cohorts retain their source-category distributions; the RISK counts describe the cohort masterlist (911), including the 80 participants excluded from the analytic sample as not included in the study, who did not enter the models. Categories are not pooled on a raw monetary or occupational scale. EDIS contributes education only; current employment in PATH and SLAS was not used as occupational position.

#### eTable 30. Sex Modification of the Primary Vascular Risk–Brain and Brain–Cognition Associations

| **Exposure** | **Outcome** | **Stratum / model** | **k, M/F** | **n, M/F** | **β, men (95% CI)** | **β, women (95% CI)** | **Interaction P** | **q, family** |
| --- | --- | --- | --- | --- | --- | --- | --- | --- |
| **Vascular risk factor → brain marker** |  |  |  |  |  |  |  |  |
| Hypertension | Whole-brain WMH | UBO WMH stratum | 7/7 | 1622/2058 | 0.262 (0.162 to 0.362) | 0.210 (0.087 to 0.334) | 0.61 | 0.99 |
| Hypertension | Periventricular WMH | UBO WMH stratum | 7/7 | 1622/2058 | 0.263 (0.160 to 0.365) | 0.192 (0.082 to 0.303) | 0.42 | 0.99 |
| Hypertension | Deep WMH | UBO WMH stratum | 7/7 | 1622/2058 | 0.233 (0.138 to 0.328) | 0.239 (0.128 to 0.349) | 0.88 | 0.99 |
| Hypertension | Total grey matter | FreeSurfer | 11/11 | 2327/2832 | −0.072 (−0.124 to −0.020) | −0.059 (−0.105 to −0.013) | 0.71 | 0.98 |
| Hypertension | Cortical thickness | FreeSurfer | 10/10 | 1919/2384 | −0.044 (−0.170 to 0.081) | −0.085 (−0.193 to 0.023) | 0.65 | 0.98 |
| Hypertension | Subcortical grey matter | FreeSurfer | 10/10 | 1923/2385 | −0.029 (−0.099 to 0.041) | 0.033 (−0.026 to 0.092) | 0.19 | 0.82 |
| Hypertension | Hippocampal volume | FreeSurfer | 11/11 | 2329/2842 | −0.049 (−0.168 to 0.069) | −0.021 (−0.086 to 0.043) | 0.57 | >0.99 |
| Hypertension | Thalamic volume | FreeSurfer | 10/10 | 1923/2385 | −0.061 (−0.150 to 0.028) | 0.014 (−0.047 to 0.076) | 0.13 | 0.82 |
| Hypertension | Amygdala volume | FreeSurfer | 10/10 | 1923/2385 | −0.013 (−0.107 to 0.082) | −0.011 (−0.106 to 0.084) | >0.99 | >0.99 |
| Hypertension | Putamen volume | FreeSurfer | 10/10 | 1923/2385 | 0.005 (−0.099 to 0.109) | 0.028 (−0.066 to 0.122) | 0.75 | >0.99 |
| Hypertension | Accumbens volume | FreeSurfer | 10/10 | 1923/2385 | −0.224 (−0.315 to −0.133) | −0.094 (−0.169 to −0.019) | 0.03 | 0.72 |
| Hypertension | Basal-ganglia PVS count | Count (negative binomial) | 7/7 | 1657/2097 | 0.108 (−0.021 to 0.238) | 0.046 (−0.073 to 0.165) | 0.49 | 0.88 |
| Hypertension | Centrum-semiovale PVS count | Count (negative binomial) | 7/7 | 1657/2097 | 0.126 (−0.098 to 0.351) | 0.188 (−0.033 to 0.409) | 0.70 | 0.88 |
| Hypertension | Total PVS count | Count (negative binomial) | 7/7 | 1657/2097 | 0.107 (−0.010 to 0.225) | 0.075 (−0.044 to 0.193) | 0.69 | 0.88 |
| Hypertension | Lacune count | Count (negative binomial) | 6/7 | 1607/2410 | 0.516 (−0.201 to 1.232) | 0.382 (0.016 to 0.749) | 0.82 | 0.88 |
| Hypertension | Basal-ganglia PVS presence | Presence (logistic) | 7/7 | 1657/2097 | 0.092 (−0.126 to 0.309) | −0.025 (−0.214 to 0.163) | 0.42 | 0.81 |
| Hypertension | Lacune presence | Presence (logistic) | 7/8 | 2007/2565 | 0.309 (−0.313 to 0.930) | 0.353 (−0.007 to 0.712) | 0.90 | 0.90 |
| Diabetes | Whole-brain WMH | UBO WMH stratum | 7/7 | 1621/2054 | 0.189 (−0.003 to 0.381) | 0.173 (0.055 to 0.291) | 0.89 | 0.99 |
| Diabetes | Periventricular WMH | UBO WMH stratum | 7/7 | 1621/2054 | 0.192 (0.009 to 0.376) | 0.178 (0.062 to 0.294) | 0.92 | 0.99 |
| Diabetes | Deep WMH | UBO WMH stratum | 7/7 | 1621/2054 | 0.111 (−0.077 to 0.299) | 0.123 (−0.006 to 0.251) | 0.96 | 0.99 |
| Diabetes | Total grey matter | FreeSurfer | 11/11 | 2319/2819 | −0.055 (−0.165 to 0.054) | −0.113 (−0.212 to −0.013) | 0.44 | 0.98 |
| Diabetes | Cortical thickness | FreeSurfer | 10/10 | 1911/2371 | −0.066 (−0.185 to 0.054) | −0.070 (−0.189 to 0.048) | 0.96 | 0.98 |
| Diabetes | Subcortical grey matter | FreeSurfer | 10/10 | 1915/2372 | −0.122 (−0.217 to −0.026) | −0.128 (−0.213 to −0.044) | 0.93 | >0.99 |
| Diabetes | Hippocampal volume | FreeSurfer | 11/11 | 2321/2829 | −0.104 (−0.229 to 0.021) | NA (NA to NA) | 0.62 | >0.99 |
| Diabetes | Thalamic volume | FreeSurfer | 10/10 | 1915/2372 | −0.104 (−0.225 to 0.017) | −0.167 (−0.257 to −0.078) | 0.41 | >0.99 |
| Diabetes | Amygdala volume | FreeSurfer | 10/10 | 1915/2372 | −0.092 (−0.199 to 0.015) | 0.008 (−0.097 to 0.113) | 0.19 | 0.82 |
| Diabetes | Putamen volume | FreeSurfer | 10/10 | 1915/2372 | −0.144 (−0.248 to −0.041) | −0.128 (−0.269 to 0.012) | 0.75 | >0.99 |
| Diabetes | Accumbens volume | FreeSurfer | 10/10 | 1915/2372 | −0.130 (−0.297 to 0.037) | −0.235 (−0.351 to −0.120) | 0.40 | >0.99 |
| Diabetes | Basal-ganglia PVS count | Count (negative binomial) | 7/7 | 1657/2093 | 0.091 (−0.110 to 0.292) | −0.086 (−0.405 to 0.233) | 0.47 | 0.88 |
| Diabetes | Centrum-semiovale PVS count | Count (negative binomial) | 6/7 | 1590/2093 | −0.274 (−0.576 to 0.029) | −0.205 (−0.544 to 0.135) | 0.77 | 0.88 |
| Diabetes | Total PVS count | Count (negative binomial) | 7/7 | 1657/2093 | 0.033 (−0.113 to 0.179) | −0.121 (−0.407 to 0.165) | 0.46 | 0.88 |
| Diabetes | Lacune count | Count (negative binomial) | 6/7 | 1607/2408 | 0.632 (0.309 to 0.954) | 0.326 (−0.044 to 0.696) | 0.22 | 0.88 |
| Diabetes | Basal-ganglia PVS presence | Presence (logistic) | 7/7 | 1657/2093 | −0.024 (−0.423 to 0.374) | −0.234 (−0.751 to 0.282) | 0.59 | 0.81 |
| Diabetes | Lacune presence | Presence (logistic) | 7/8 | 2007/2561 | 0.555 (0.225 to 0.885) | 0.416 (0.039 to 0.792) | 0.58 | 0.81 |
| BMI (per kg/m²) | Whole-brain WMH | UBO WMH stratum | 6/6 | 1233/1446 | 0.016 (0.001 to 0.030) | 0.013 (−0.012 to 0.037) | 0.99 | 0.99 |
| BMI (per kg/m²) | Periventricular WMH | UBO WMH stratum | 6/6 | 1233/1446 | 0.018 (0.003 to 0.033) | 0.012 (−0.009 to 0.034) | 0.82 | 0.99 |
| BMI (per kg/m²) | Deep WMH | UBO WMH stratum | 6/6 | 1233/1446 | 0.010 (−0.003 to 0.024) | 0.017 (−0.007 to 0.040) | 0.54 | 0.99 |
| BMI (per kg/m²) | Total grey matter | FreeSurfer | 9/9 | 1517/1755 | −0.008 (−0.021 to 0.005) | −0.002 (−0.012 to 0.009) | 0.46 | 0.98 |
| BMI (per kg/m²) | Cortical thickness | FreeSurfer | 9/9 | 1513/1754 | −0.001 (−0.016 to 0.013) | −0.002 (−0.012 to 0.008) | 0.91 | 0.98 |
| BMI (per kg/m²) | Subcortical grey matter | FreeSurfer | 9/9 | 1517/1755 | −0.002 (−0.015 to 0.012) | 0.007 (−0.002 to 0.016) | 0.23 | 0.91 |
| BMI (per kg/m²) | Hippocampal volume | FreeSurfer | 9/9 | 1517/1755 | 0.004 (−0.009 to 0.016) | 0.003 (−0.009 to 0.016) | >0.99 | >0.99 |
| BMI (per kg/m²) | Thalamic volume | FreeSurfer | 9/9 | 1517/1755 | −0.003 (−0.017 to 0.010) | 0.009 (−0.002 to 0.020) | 0.16 | 0.82 |
| BMI (per kg/m²) | Amygdala volume | FreeSurfer | 9/9 | 1517/1755 | 0.006 (−0.007 to 0.018) | 0.020 (0.010 to 0.029) | 0.09 | 0.82 |
| BMI (per kg/m²) | Putamen volume | FreeSurfer | 9/9 | 1517/1755 | −0.001 (−0.017 to 0.014) | −0.001 (−0.016 to 0.014) | >0.99 | >0.99 |
| BMI (per kg/m²) | Accumbens volume | FreeSurfer | 9/9 | 1517/1755 | −0.024 (−0.047 to −0.001) | −0.006 (−0.020 to 0.008) | 0.11 | 0.82 |
| BMI (per kg/m²) | Basal-ganglia PVS count | Count (negative binomial) | 6/5 | 1268/1421 | −0.006 (−0.036 to 0.024) | −0.013 (−0.028 to 0.002) | 0.44 | 0.88 |
| BMI (per kg/m²) | Centrum-semiovale PVS count | Count (negative binomial) | 6/6 | 1268/1478 | 0.005 (−0.029 to 0.039) | −0.008 (−0.046 to 0.030) | 0.67 | 0.88 |
| BMI (per kg/m²) | Total PVS count | Count (negative binomial) | 6/6 | 1268/1478 | −0.002 (−0.024 to 0.020) | −0.012 (−0.026 to 0.002) | 0.26 | 0.88 |
| BMI (per kg/m²) | Lacune count | Count (negative binomial) | 4/5 | 865/1420 | 0.020 (−0.092 to 0.132) | −0.011 (−0.080 to 0.058) | 0.53 | 0.88 |
| BMI (per kg/m²) | Basal-ganglia PVS presence | Presence (logistic) | 6/6 | 1268/1478 | −0.034 (−0.091 to 0.022) | −0.036 (−0.065 to −0.007) | 0.84 | 0.89 |
| BMI (per kg/m²) | Lacune presence | Presence (logistic) | 4/5 | 1148/1420 | 0.003 (−0.090 to 0.097) | −0.025 (−0.076 to 0.025) | 0.54 | 0.81 |
| Current smoking (vs never) | Whole-brain WMH | UBO WMH stratum | 6/4 | 860/829 | 0.258 (0.064 to 0.453) | 0.090 (−0.153 to 0.332) | 0.29 | 0.99 |
| Current smoking (vs never) | Periventricular WMH | UBO WMH stratum | 6/4 | 860/829 | 0.275 (0.076 to 0.474) | 0.132 (−0.107 to 0.371) | 0.36 | 0.99 |
| Current smoking (vs never) | Deep WMH | UBO WMH stratum | 6/4 | 860/829 | 0.206 (0.021 to 0.392) | 0.048 (−0.212 to 0.308) | 0.33 | 0.99 |
| Current smoking (vs never) | Total grey matter | FreeSurfer | 9/5 | 1266/966 | −0.095 (−0.181 to −0.009) | −0.027 (−0.163 to 0.109) | 0.41 | 0.98 |
| Current smoking (vs never) | Cortical thickness | FreeSurfer | 8/5 | 995/965 | −0.101 (−0.316 to 0.115) | −0.097 (−0.391 to 0.196) | 0.98 | 0.98 |
| Current smoking (vs never) | Subcortical grey matter | FreeSurfer | 8/5 | 997/966 | −0.120 (−0.248 to 0.007) | −0.021 (−0.177 to 0.135) | 0.34 | >0.99 |
| Current smoking (vs never) | Hippocampal volume | FreeSurfer | 9/5 | 1268/966 | −0.094 (−0.226 to 0.038) | −0.074 (−0.268 to 0.121) | 0.87 | >0.99 |
| Current smoking (vs never) | Thalamic volume | FreeSurfer | 8/5 | 997/966 | −0.132 (−0.275 to 0.012) | −0.093 (−0.266 to 0.081) | 0.73 | >0.99 |
| Current smoking (vs never) | Amygdala volume | FreeSurfer | 8/5 | 997/966 | −0.200 (−0.363 to −0.037) | −0.031 (−0.293 to 0.231) | 0.16 | 0.82 |
| Current smoking (vs never) | Putamen volume | FreeSurfer | 8/5 | 997/966 | −0.022 (−0.197 to 0.154) | 0.017 (−0.226 to 0.259) | 0.77 | >0.99 |
| Current smoking (vs never) | Accumbens volume | FreeSurfer | 8/5 | 997/966 | −0.098 (−0.282 to 0.086) | −0.069 (−0.288 to 0.150) | 0.83 | >0.99 |
| Current smoking (vs never) | Basal-ganglia PVS count | Count (negative binomial) | 6/4 | 871/849 | 0.039 (−0.222 to 0.301) | 0.060 (−0.428 to 0.549) | 0.60 | 0.88 |
| Current smoking (vs never) | Centrum-semiovale PVS count | Count (negative binomial) | 5/4 | 826/849 | −0.017 (−0.647 to 0.612) | 0.238 (−0.365 to 0.840) | 0.67 | 0.88 |
| Current smoking (vs never) | Total PVS count | Count (negative binomial) | 6/4 | 871/849 | −0.016 (−0.306 to 0.274) | 0.085 (−0.349 to 0.519) | 0.60 | 0.88 |
| Current smoking (vs never) | Lacune count | Count (negative binomial) | 5/4 | 870/847 | 0.501 (−0.089 to 1.092) | 0.665 (−0.237 to 1.568) | 0.78 | 0.88 |
| Current smoking (vs never) | Basal-ganglia PVS presence | Presence (logistic) | 6/4 | 871/849 | −0.117 (−0.557 to 0.324) | 0.406 (−0.160 to 0.972) | 0.15 | 0.79 |
| Current smoking (vs never) | Lacune presence | Presence (logistic) | 6/4 | 1105/847 | 0.771 (0.115 to 1.427) | 0.530 (−0.358 to 1.417) | 0.70 | 0.87 |
| Heavy alcohol (vs moderate) | Whole-brain WMH | UBO WMH stratum | 6/4 | 1167/929 | 0.129 (−0.002 to 0.261) | 0.092 (−0.095 to 0.280) | 0.79 | 0.99 |
| Heavy alcohol (vs moderate) | Periventricular WMH | UBO WMH stratum | 6/4 | 1167/929 | 0.128 (−0.007 to 0.263) | 0.094 (−0.081 to 0.269) | 0.79 | 0.99 |
| Heavy alcohol (vs moderate) | Deep WMH | UBO WMH stratum | 6/4 | 1167/929 | 0.107 (−0.013 to 0.228) | 0.092 (−0.071 to 0.255) | 0.88 | 0.99 |
| Heavy alcohol (vs moderate) | Total grey matter | FreeSurfer | 7/4 | 1212/929 | −0.084 (−0.171 to 0.003) | −0.080 (−0.191 to 0.031) | 0.94 | 0.98 |
| Heavy alcohol (vs moderate) | Cortical thickness | FreeSurfer | 7/4 | 1208/929 | −0.112 (−0.235 to 0.011) | −0.032 (−0.205 to 0.141) | 0.45 | 0.98 |
| Heavy alcohol (vs moderate) | Subcortical grey matter | FreeSurfer | 7/4 | 1212/929 | −0.077 (−0.168 to 0.015) | −0.118 (−0.231 to −0.005) | 0.58 | >0.99 |
| Heavy alcohol (vs moderate) | Hippocampal volume | FreeSurfer | 7/4 | 1212/929 | −0.108 (−0.226 to 0.010) | −0.146 (−0.280 to −0.011) | 0.68 | >0.99 |
| Heavy alcohol (vs moderate) | Thalamic volume | FreeSurfer | 7/4 | 1212/929 | −0.070 (−0.172 to 0.033) | −0.119 (−0.239 to 0.002) | 0.54 | >0.99 |
| Heavy alcohol (vs moderate) | Amygdala volume | FreeSurfer | 7/4 | 1212/929 | −0.089 (−0.219 to 0.042) | −0.067 (−0.307 to 0.172) | 0.97 | >0.99 |
| Heavy alcohol (vs moderate) | Putamen volume | FreeSurfer | 7/4 | 1212/929 | −0.040 (−0.152 to 0.072) | −0.059 (−0.198 to 0.081) | 0.84 | >0.99 |
| Heavy alcohol (vs moderate) | Accumbens volume | FreeSurfer | 7/4 | 1212/929 | −0.082 (−0.210 to 0.047) | −0.070 (−0.221 to 0.081) | 0.91 | >0.99 |
| Heavy alcohol (vs moderate) | Basal-ganglia PVS count | Count (negative binomial) | 6/4 | 1194/960 | −0.090 (−0.303 to 0.122) | −0.136 (−0.331 to 0.059) | 0.68 | 0.88 |
| Heavy alcohol (vs moderate) | Centrum-semiovale PVS count | Count (negative binomial) | 6/4 | 1194/960 | −0.031 (−0.295 to 0.233) | 0.013 (−0.429 to 0.455) | 0.72 | 0.88 |
| Heavy alcohol (vs moderate) | Total PVS count | Count (negative binomial) | 6/4 | 1194/960 | −0.103 (−0.319 to 0.112) | −0.078 (−0.265 to 0.109) | 0.94 | 0.94 |
| Heavy alcohol (vs moderate) | Lacune count | Count (negative binomial) | 3/3 | 722/921 | −0.717 (−2.021 to 0.586) | −0.261 (−1.043 to 0.520) | 0.57 | 0.88 |
| Heavy alcohol (vs moderate) | Basal-ganglia PVS presence | Presence (logistic) | 6/4 | 1194/960 | −0.248 (−0.579 to 0.083) | −0.080 (−0.586 to 0.426) | 0.60 | 0.81 |
| Heavy alcohol (vs moderate) | Lacune presence | Presence (logistic) | 6/3 | 1193/921 | −0.427 (−1.209 to 0.355) | −0.060 (−0.966 to 0.845) | 0.55 | 0.81 |
| APOE ε4 carrier | Whole-brain WMH | UBO WMH stratum | 6/6 | 1214/1417 | 0.144 (0.022 to 0.266) | 0.074 (−0.034 to 0.181) | 0.40 | 0.99 |
| APOE ε4 carrier | Periventricular WMH | UBO WMH stratum | 6/6 | 1214/1417 | 0.144 (0.019 to 0.268) | 0.064 (−0.042 to 0.170) | 0.34 | 0.99 |
| APOE ε4 carrier | Deep WMH | UBO WMH stratum | 6/6 | 1214/1417 | 0.104 (−0.011 to 0.220) | 0.107 (−0.011 to 0.226) | 0.97 | 0.99 |
| APOE ε4 carrier | Total grey matter | FreeSurfer | 8/9 | 1650/1919 | −0.003 (−0.065 to 0.060) | −0.033 (−0.100 to 0.034) | 0.55 | 0.98 |
| APOE ε4 carrier | Cortical thickness | FreeSurfer | 7/8 | 1328/1588 | 0.033 (−0.138 to 0.203) | −0.010 (−0.118 to 0.099) | 0.55 | 0.98 |
| APOE ε4 carrier | Subcortical grey matter | FreeSurfer | 7/8 | 1332/1588 | 0.019 (−0.069 to 0.106) | −0.034 (−0.110 to 0.042) | 0.37 | >0.99 |
| APOE ε4 carrier | Hippocampal volume | FreeSurfer | 8/9 | 1650/1918 | −0.095 (−0.198 to 0.008) | −0.104 (−0.188 to −0.020) | 0.89 | >0.99 |
| APOE ε4 carrier | Thalamic volume | FreeSurfer | 7/8 | 1332/1588 | −0.039 (−0.156 to 0.079) | −0.019 (−0.100 to 0.062) | >0.99 | >0.99 |
| APOE ε4 carrier | Amygdala volume | FreeSurfer | 7/8 | 1332/1588 | −0.057 (−0.228 to 0.113) | −0.159 (−0.253 to −0.064) | 0.05 | 0.81 |
| APOE ε4 carrier | Putamen volume | FreeSurfer | 7/8 | 1332/1588 | 0.056 (−0.047 to 0.160) | 0.019 (−0.077 to 0.115) | 0.60 | >0.99 |
| APOE ε4 carrier | Accumbens volume | FreeSurfer | 7/8 | 1332/1588 | 0.080 (−0.140 to 0.299) | −0.117 (−0.219 to −0.016) | 0.01 | 0.67 |
| APOE ε4 carrier | Basal-ganglia PVS count | Count (negative binomial) | 6/6 | 1218/1410 | −0.047 (−0.247 to 0.154) | 0.006 (−0.146 to 0.159) | 0.42 | 0.88 |
| APOE ε4 carrier | Centrum-semiovale PVS count | Count (negative binomial) | 6/6 | 1218/1410 | 0.031 (−0.285 to 0.346) | 0.119 (−0.161 to 0.400) | 0.58 | 0.88 |
| APOE ε4 carrier | Total PVS count | Count (negative binomial) | 6/6 | 1218/1410 | 0.016 (−0.233 to 0.265) | 0.034 (−0.112 to 0.181) | 0.52 | 0.88 |
| APOE ε4 carrier | Lacune count | Count (negative binomial) | 5/6 | 1145/1639 | 0.204 (−0.238 to 0.646) | 0.120 (−0.324 to 0.565) | 0.79 | 0.88 |
| APOE ε4 carrier | Basal-ganglia PVS presence | Presence (logistic) | 6/6 | 1218/1410 | −0.167 (−0.435 to 0.101) | 0.065 (−0.178 to 0.308) | 0.21 | 0.81 |
| APOE ε4 carrier | Lacune presence | Presence (logistic) | 6/7 | 1481/1748 | −0.045 (−0.457 to 0.367) | 0.025 (−0.412 to 0.462) | 0.82 | 0.89 |
| Current depression | Whole-brain WMH | UBO WMH stratum | 4/5 | 1072/1619 | 0.010 (−0.190 to 0.210) | 0.033 (−0.105 to 0.172) | 0.86 | 0.99 |
| Current depression | Periventricular WMH | UBO WMH stratum | 4/5 | 1072/1619 | −0.026 (−0.224 to 0.171) | 0.040 (−0.097 to 0.177) | 0.59 | 0.99 |
| Current depression | Deep WMH | UBO WMH stratum | 4/5 | 1072/1619 | 0.028 (−0.253 to 0.309) | 0.018 (−0.132 to 0.169) | 0.79 | 0.99 |
| Current depression | Total grey matter | FreeSurfer | 8/9 | 1777/2392 | −0.079 (−0.227 to 0.069) | −0.040 (−0.146 to 0.067) | 0.63 | 0.98 |
| Current depression | Cortical thickness | FreeSurfer | 7/8 | 1373/1946 | −0.092 (−0.261 to 0.078) | −0.059 (−0.188 to 0.070) | 0.76 | 0.98 |
| Current depression | Subcortical grey matter | FreeSurfer | 7/8 | 1373/1946 | 0.015 (−0.113 to 0.143) | 0.034 (−0.130 to 0.199) | 0.96 | >0.99 |
| Current depression | Hippocampal volume | FreeSurfer | 8/9 | 1779/2401 | −0.104 (−0.245 to 0.038) | 0.004 (−0.147 to 0.154) | 0.44 | >0.99 |
| Current depression | Thalamic volume | FreeSurfer | 7/8 | 1373/1946 | −0.023 (−0.166 to 0.121) | −0.039 (−0.192 to 0.114) | 0.70 | >0.99 |
| Current depression | Amygdala volume | FreeSurfer | 7/8 | 1373/1946 | 0.044 (−0.121 to 0.210) | −0.025 (−0.149 to 0.099) | 0.51 | >0.99 |
| Current depression | Accumbens volume | FreeSurfer | 7/8 | 1373/1946 | 0.073 (−0.095 to 0.241) | −0.082 (−0.209 to 0.045) | 0.15 | 0.82 |
| Current depression | Basal-ganglia PVS count | Count (negative binomial) | 4/5 | 1074/1619 | 0.135 (−0.154 to 0.425) | −0.037 (−0.272 to 0.197) | 0.35 | 0.88 |
| Current depression | Centrum-semiovale PVS count | Count (negative binomial) | 4/5 | 1074/1619 | −0.373 (−0.935 to 0.189) | 0.096 (−0.322 to 0.514) | 0.19 | 0.88 |
| Current depression | Total PVS count | Count (negative binomial) | 4/5 | 1074/1619 | 0.010 (−0.260 to 0.279) | −0.005 (−0.207 to 0.198) | 0.93 | 0.94 |
| Current depression | Lacune count | Count (negative binomial) | 3/5 | 1080/1943 | 0.266 (−0.747 to 1.279) | −0.049 (−0.579 to 0.481) | 0.33 | 0.88 |
| Current depression | Basal-ganglia PVS presence | Presence (logistic) | 4/5 | 1074/1619 | 0.150 (−0.282 to 0.583) | −0.158 (−0.710 to 0.395) | 0.36 | 0.81 |
| Current depression | Lacune presence | Presence (logistic) | 4/6 | 1430/2091 | 0.656 (−0.223 to 1.535) | 0.011 (−0.529 to 0.551) | 0.10 | 0.79 |
| Education (per year) | Whole-brain WMH | UBO WMH stratum | 7/8 | 1623/2089 | −0.018 (−0.034 to −0.001) | −0.018 (−0.029 to −0.008) | 0.97 | 0.99 |
| Education (per year) | Periventricular WMH | UBO WMH stratum | 7/8 | 1623/2089 | −0.019 (−0.035 to −0.003) | −0.017 (−0.027 to −0.007) | 0.76 | 0.99 |
| Education (per year) | Deep WMH | UBO WMH stratum | 7/8 | 1623/2089 | −0.009 (−0.027 to 0.009) | −0.022 (−0.034 to −0.011) | 0.27 | 0.99 |
| Education (per year) | Total grey matter | FreeSurfer | 11/12 | 2328/2863 | 0.010 (0.000 to 0.019) | 0.013 (0.005 to 0.021) | 0.60 | 0.98 |
| Education (per year) | Cortical thickness | FreeSurfer | 10/11 | 1920/2415 | 0.003 (−0.010 to 0.015) | 0.011 (0.001 to 0.020) | 0.22 | 0.98 |
| Education (per year) | Subcortical grey matter | FreeSurfer | 10/11 | 1924/2416 | 0.010 (−0.001 to 0.020) | 0.005 (−0.013 to 0.023) | 0.96 | >0.99 |
| Education (per year) | Hippocampal volume | FreeSurfer | 11/12 | 2330/2873 | 0.008 (−0.002 to 0.017) | 0.013 (0.005 to 0.021) | 0.38 | >0.99 |
| Education (per year) | Thalamic volume | FreeSurfer | 10/11 | 1924/2416 | 0.007 (−0.007 to 0.021) | 0.009 (−0.006 to 0.025) | 0.76 | >0.99 |
| Education (per year) | Amygdala volume | FreeSurfer | 10/11 | 1924/2416 | 0.008 (−0.003 to 0.019) | 0.011 (0.000 to 0.022) | 0.63 | >0.99 |
| Education (per year) | Putamen volume | FreeSurfer | 10/11 | 1924/2416 | 0.008 (−0.002 to 0.019) | 0.000 (−0.021 to 0.022) | 0.91 | >0.99 |
| Education (per year) | Accumbens volume | FreeSurfer | 10/11 | 1924/2416 | 0.007 (−0.005 to 0.018) | 0.006 (−0.004 to 0.016) | 0.95 | >0.99 |
| Education (per year) | Basal-ganglia PVS count | Count (negative binomial) | 7/8 | 1659/2128 | −0.021 (−0.036 to −0.006) | 0.017 (0.000 to 0.034) | <0.001 | 0.03 |
| Education (per year) | Centrum-semiovale PVS count | Count (negative binomial) | 7/7 | 1659/2097 | 0.018 (−0.008 to 0.045) | 0.011 (−0.017 to 0.038) | 0.69 | 0.88 |
| Education (per year) | Total PVS count | Count (negative binomial) | 7/8 | 1659/2128 | −0.009 (−0.023 to 0.005) | 0.018 (0.000 to 0.037) | 0.04 | 0.61 |
| Education (per year) | Lacune count | Count (negative binomial) | 6/8 | 1609/2441 | −0.023 (−0.092 to 0.046) | −0.003 (−0.056 to 0.051) | 0.62 | 0.88 |
| Education (per year) | Basal-ganglia PVS presence | Presence (logistic) | 7/8 | 1659/2128 | −0.015 (−0.043 to 0.012) | 0.026 (0.001 to 0.051) | 0.03 | 0.47 |
| Education (per year) | Lacune presence | Presence (logistic) | 7/9 | 2009/2596 | −0.028 (−0.072 to 0.016) | −0.003 (−0.050 to 0.043) | 0.45 | 0.81 |
| **Brain marker → cognition** |  |  |  |  |  |  |  |  |
| Hippocampal volume | Memory | All cohorts | 10/11 | 1853/2137 | 0.066 (0.018 to 0.114) | 0.072 (−0.006 to 0.149) | 0.89 | 0.89 |
| Hippocampal volume | Processing speed | All cohorts | 9/10 | 2019/2465 | 0.144 (0.073 to 0.215) | 0.099 (0.029 to 0.169) | 0.38 | 0.66 |
| Hippocampal volume | Global cognition (screening) | All cohorts | 10/11 | 1982/2409 | 0.125 (0.054 to 0.197) | 0.090 (0.012 to 0.168) | 0.53 | 0.86 |
| Hippocampal volume | Language | All cohorts | 8/10 | 1576/1804 | 0.130 (0.077 to 0.183) | 0.036 (−0.063 to 0.135) | 0.21 | 0.50 |
| Whole-brain WMH | Memory | All cohorts | 7/8 | 1576/1828 | −0.037 (−0.085 to 0.012) | −0.049 (−0.101 to 0.004) | 0.73 | 0.89 |
| Whole-brain WMH | Processing speed | All cohorts | 8/9 | 1892/2311 | −0.053 (−0.095 to −0.010) | −0.067 (−0.135 to 0.002) | 0.73 | 0.79 |
| Whole-brain WMH | Global cognition (screening) | All cohorts | 8/9 | 1751/2169 | −0.061 (−0.156 to 0.033) | −0.062 (−0.118 to −0.005) | 0.75 | 0.86 |
| Whole-brain WMH | Language | All cohorts | 5/7 | 1298/1495 | −0.027 (−0.098 to 0.043) | −0.081 (−0.149 to −0.013) | 0.29 | 0.50 |
| Total grey matter | Memory | All cohorts | 10/11 | 1850/2127 | 0.021 (−0.059 to 0.102) | 0.042 (−0.028 to 0.111) | 0.72 | 0.89 |
| Total grey matter | Processing speed | All cohorts | 9/10 | 2016/2455 | 0.132 (0.028 to 0.235) | 0.156 (0.061 to 0.251) | 0.73 | 0.79 |
| Total grey matter | Global cognition (screening) | All cohorts | 11/12 | 2040/2484 | 0.100 (0.048 to 0.152) | 0.111 (0.048 to 0.174) | 0.75 | 0.86 |
| Total grey matter | Language | All cohorts | 8/10 | 1573/1794 | 0.065 (−0.016 to 0.146) | 0.033 (−0.050 to 0.115) | 0.58 | 0.68 |
| Cortical thickness | Memory | All cohorts | 9/10 | 1442/1679 | −0.007 (−0.059 to 0.045) | 0.020 (−0.029 to 0.069) | 0.46 | 0.89 |
| Cortical thickness | Processing speed | All cohorts | 8/9 | 1609/2009 | 0.023 (−0.027 to 0.073) | 0.026 (−0.037 to 0.089) | 0.79 | 0.79 |
| Cortical thickness | Global cognition (screening) | All cohorts | 9/10 | 1571/1951 | 0.033 (−0.021 to 0.087) | 0.002 (−0.062 to 0.066) | 0.44 | 0.86 |
| Cortical thickness | Language | All cohorts | 7/9 | 1165/1346 | 0.049 (−0.011 to 0.109) | 0.042 (−0.015 to 0.098) | 0.87 | 0.87 |
| Basal-ganglia PVS count | Memory | All cohorts | 6/7 | 1196/1404 | 0.044 (−0.001 to 0.089) | −0.009 (−0.047 to 0.029) | 0.07 | 0.50 |
| Basal-ganglia PVS count | Processing speed | All cohorts | 7/8 | 1511/1894 | −0.044 (−0.077 to −0.012) | 0.008 (−0.033 to 0.049) | 0.07 | 0.46 |
| Basal-ganglia PVS count | Global cognition (screening) | All cohorts | 6/7 | 1306/1664 | −0.035 (−0.070 to 0.000) | −0.004 (−0.037 to 0.030) | 0.20 | 0.86 |
| Basal-ganglia PVS count | Language | All cohorts | 4/6 | 917/1070 | 0.037 (−0.008 to 0.082) | −0.012 (−0.055 to 0.031) | 0.12 | 0.44 |
| Lacune count | Memory | All cohorts | 7/8 | 1597/1860 | −0.084 (−0.209 to 0.041) | −0.111 (−0.221 to −0.002) | 0.71 | 0.89 |
| Lacune count | Processing speed | All cohorts | 8/9 | 1928/2359 | −0.108 (−0.286 to 0.070) | 0.025 (−0.128 to 0.178) | 0.22 | 0.51 |
| Lacune count | Global cognition (screening) | All cohorts | 7/8 | 1726/2130 | −0.088 (−0.221 to 0.045) | −0.138 (−0.295 to 0.020) | 0.64 | 0.86 |
| Lacune count | Language | All cohorts | 5/7 | 1317/1524 | −0.161 (−0.255 to −0.067) | −0.066 (−0.225 to 0.094) | 0.44 | 0.61 |
| Lacune presence | Memory | All cohorts | 7/8 | 1597/1860 | −0.158 (−0.397 to 0.081) | −0.134 (−0.298 to 0.031) | 0.86 | 0.89 |
| Lacune presence | Processing speed | All cohorts | 8/9 | 1928/2359 | −0.145 (−0.424 to 0.134) | 0.054 (−0.141 to 0.250) | 0.19 | 0.51 |
| Lacune presence | Global cognition (screening) | All cohorts | 7/8 | 1726/2130 | −0.118 (−0.309 to 0.073) | −0.149 (−0.309 to 0.011) | 0.86 | 0.86 |
| Lacune presence | Language | All cohorts | 5/7 | 1317/1524 | −0.286 (−0.455 to −0.118) | −0.077 (−0.280 to 0.127) | 0.12 | 0.44 |

Sensitivity analysis on the current analytic sample with the refitted harmonised measures. For each primary risk–brain and brain–cognition comparison, cohort-specific models were fitted separately in men and women (same covariates as the primary models: age, education, and intracranial volume where applicable), pooled by restricted-maximum-likelihood random effects within sex, and the sex difference in the pooled slope was tested by a sex moderator in the second-stage model (QM test; interaction P). k, contributing cohorts; n, participants; M, men; F, women. β is in within-cohort SD units per exposure contrast for continuous outcomes, log rate ratio for counts, and log odds ratio for presence outcomes. q, family: Benjamini–Hochberg within the outcome family. Of 163 interaction tests, 0 met the FDR threshold across all families and 1 met it within its family (education (per year) × sex on basal-ganglia PVS count; interaction P < 0.001; q = 0.03). In that cell, each year of education was associated with fewer basal-ganglia PVS in men and with no association in women; education differs by sex and cohort in these generations (women had less education than men in KLOSCAD, MAS, CU-RISK, and SLAS), the pooled education–basal-ganglia PVS association was null (rate ratio per year, 1.00), and the interaction did not survive pooled correction, so it is not interpreted as a sex-specific vascular mechanism. Hypertension–WMH and diabetes–WMH slopes were similar in men and women (interaction P ≥ 0.43). Single-cohort WMH strata are descriptive. WMH models exclude the 13 CU-RISK measurements that failed quality control. A nonsignificant interaction does not establish equal association magnitudes.

#### eTable 31. Ethnoracial Group Contrasts for Brain Volumes Under Unprotected Versus Ethnoracial-Group-Protected ComBat-GAM Harmonisation

| **Outcome** | **Head-size adjustment** | **Contrast** | **k** | **n** | **Unprotected, SD (95% CI)** | **q** | **Protected, SD (95% CI)** | **q** | **Difference, SD** |
| --- | --- | --- | --- | --- | --- | --- | --- | --- | --- |
| Total grey matter | None | White − East Asian | 14 | 5241 | 0.471 (0.300 to 0.642) | <0.001 | 0.562 (0.391 to 0.732) | <0.001 | 0.091 |
| Total grey matter | None | White − South Asian | 14 | 5241 | 0.928 (0.763 to 1.093) | <0.001 | 1.023 (0.858 to 1.188) | <0.001 | 0.095 |
| Total grey matter | None | East Asian − South Asian | 14 | 5241 | 0.456 (0.346 to 0.567) | <0.001 | 0.461 (0.351 to 0.571) | <0.001 | 0.005 |
| Total grey matter | eTIV | White − East Asian | 14 | 5241 | 0.270 (0.130 to 0.411) | <0.001 | 0.362 (0.221 to 0.502) | <0.001 | 0.091 |
| Total grey matter | eTIV | White − South Asian | 14 | 5241 | 0.493 (0.357 to 0.630) | <0.001 | 0.590 (0.453 to 0.726) | <0.001 | 0.096 |
| Total grey matter | eTIV | East Asian − South Asian | 14 | 5241 | 0.223 (0.132 to 0.314) | <0.001 | 0.228 (0.137 to 0.319) | <0.001 | 0.005 |
| Subcortical grey matter | None | White − East Asian | 12 | 4243 | 0.215 (0.020 to 0.410) | 0.041 | 0.226 (0.031 to 0.421) | 0.029 | 0.011 |
| Subcortical grey matter | None | White − South Asian | 12 | 4243 | 0.715 (0.535 to 0.895) | <0.001 | 0.710 (0.530 to 0.890) | <0.001 | −0.005 |
| Subcortical grey matter | None | East Asian − South Asian | 12 | 4243 | 0.500 (0.317 to 0.682) | <0.001 | 0.484 (0.301 to 0.666) | <0.001 | −0.016 |
| Subcortical grey matter | eTIV | White − East Asian | 12 | 4243 | 0.025 (−0.141 to 0.191) | 0.799 | 0.036 (−0.130 to 0.202) | 0.702 | 0.011 |
| Subcortical grey matter | eTIV | White − South Asian | 12 | 4243 | 0.339 (0.185 to 0.493) | <0.001 | 0.334 (0.179 to 0.488) | <0.001 | −0.006 |
| Subcortical grey matter | eTIV | East Asian − South Asian | 12 | 4243 | 0.314 (0.158 to 0.470) | <0.001 | 0.298 (0.142 to 0.453) | <0.001 | −0.016 |
| Cerebral white matter | None | White − East Asian | 14 | 5241 | −0.225 (−0.403 to −0.047) | 0.019 | −0.243 (−0.421 to −0.064) | 0.011 | −0.018 |
| Cerebral white matter | None | White − South Asian | 14 | 5241 | 0.107 (−0.065 to 0.279) | 0.254 | 0.089 (−0.083 to 0.262) | 0.323 | −0.018 |
| Cerebral white matter | None | East Asian − South Asian | 14 | 5241 | 0.332 (0.217 to 0.447) | <0.001 | 0.332 (0.217 to 0.447) | <0.001 | 0.000 |
| Cerebral white matter | eTIV | White − East Asian | 14 | 5241 | −0.423 (−0.573 to −0.273) | <0.001 | −0.441 (−0.591 to −0.290) | <0.001 | −0.018 |
| Cerebral white matter | eTIV | White − South Asian | 14 | 5241 | −0.321 (−0.467 to −0.174) | <0.001 | −0.339 (−0.485 to −0.193) | <0.001 | −0.018 |
| Cerebral white matter | eTIV | East Asian − South Asian | 14 | 5241 | 0.102 (0.005 to 0.200) | 0.052 | 0.102 (0.004 to 0.199) | 0.051 | −0.001 |
| Hippocampal volume | None | White − East Asian | 13 | 5108 | 0.098 (−0.083 to 0.279) | 0.302 | 0.134 (−0.047 to 0.316) | 0.174 | 0.036 |
| Hippocampal volume | None | White − South Asian | 13 | 5108 | 0.470 (0.295 to 0.645) | <0.001 | 0.515 (0.340 to 0.690) | <0.001 | 0.045 |
| Hippocampal volume | None | East Asian − South Asian | 13 | 5108 | 0.372 (0.255 to 0.489) | <0.001 | 0.381 (0.264 to 0.498) | <0.001 | 0.009 |
| Hippocampal volume | eTIV | White − East Asian | 13 | 5107 | −0.019 (−0.191 to 0.153) | 0.828 | 0.017 (−0.155 to 0.190) | 0.845 | 0.036 |
| Hippocampal volume | eTIV | White − South Asian | 13 | 5107 | 0.217 (0.049 to 0.384) | 0.019 | 0.262 (0.094 to 0.429) | 0.004 | 0.045 |
| Hippocampal volume | eTIV | East Asian − South Asian | 13 | 5107 | 0.236 (0.124 to 0.347) | <0.001 | 0.245 (0.133 to 0.356) | <0.001 | 0.009 |
| Accumbens volume | None | White − East Asian | 12 | 4243 | 0.196 (−0.014 to 0.407) | 0.085 | 0.248 (0.038 to 0.458) | 0.028 | 0.052 |
| Accumbens volume | None | White − South Asian | 12 | 4243 | 0.315 (0.121 to 0.510) | 0.002 | 0.379 (0.185 to 0.573) | <0.001 | 0.064 |
| Accumbens volume | None | East Asian − South Asian | 12 | 4243 | 0.119 (−0.078 to 0.316) | 0.258 | 0.131 (−0.066 to 0.328) | 0.210 | 0.012 |
| Accumbens volume | eTIV | White − East Asian | 12 | 4243 | 0.135 (−0.073 to 0.343) | 0.232 | 0.187 (−0.021 to 0.395) | 0.094 | 0.052 |
| Accumbens volume | eTIV | White − South Asian | 12 | 4243 | 0.194 (0.001 to 0.388) | 0.062 | 0.258 (0.065 to 0.452) | 0.014 | 0.064 |
| Accumbens volume | eTIV | East Asian − South Asian | 12 | 4243 | 0.059 (−0.136 to 0.254) | 0.602 | 0.071 (−0.124 to 0.266) | 0.516 | 0.012 |
| Putamen volume | None | White − East Asian | 12 | 4243 | −0.018 (−0.224 to 0.187) | 0.860 | −0.002 (−0.208 to 0.203) | 0.981 | 0.016 |
| Putamen volume | None | White − South Asian | 12 | 4243 | 0.473 (0.283 to 0.662) | <0.001 | 0.464 (0.274 to 0.654) | <0.001 | −0.009 |
| Putamen volume | None | East Asian − South Asian | 12 | 4243 | 0.491 (0.299 to 0.683) | <0.001 | 0.466 (0.274 to 0.659) | <0.001 | −0.025 |
| Putamen volume | eTIV | White − East Asian | 12 | 4243 | −0.141 (−0.335 to 0.054) | 0.188 | −0.125 (−0.319 to 0.070) | 0.240 | 0.016 |
| Putamen volume | eTIV | White − South Asian | 12 | 4243 | 0.231 (0.051 to 0.412) | 0.019 | 0.223 (0.042 to 0.403) | 0.021 | −0.009 |
| Putamen volume | eTIV | East Asian − South Asian | 12 | 4243 | 0.372 (0.190 to 0.554) | <0.001 | 0.347 (0.165 to 0.529) | <0.001 | −0.025 |
| Amygdala volume | None | White − East Asian | 12 | 4243 | 0.590 (0.385 to 0.795) | <0.001 | 0.649 (0.445 to 0.854) | <0.001 | 0.060 |
| Amygdala volume | None | White − South Asian | 12 | 4243 | 0.448 (0.259 to 0.637) | <0.001 | 0.509 (0.320 to 0.698) | <0.001 | 0.061 |
| Amygdala volume | None | East Asian − South Asian | 12 | 4243 | −0.141 (−0.333 to 0.050) | 0.178 | −0.140 (−0.332 to 0.052) | 0.174 | 0.001 |
| Amygdala volume | eTIV | White − East Asian | 12 | 4243 | 0.496 (0.298 to 0.695) | <0.001 | 0.556 (0.358 to 0.755) | <0.001 | 0.060 |
| Amygdala volume | eTIV | White − South Asian | 12 | 4243 | 0.264 (0.079 to 0.448) | 0.009 | 0.325 (0.141 to 0.509) | 0.001 | 0.061 |
| Amygdala volume | eTIV | East Asian − South Asian | 12 | 4243 | −0.233 (−0.419 to −0.047) | 0.021 | −0.231 (−0.417 to −0.045) | 0.021 | 0.002 |
| Thalamic volume | None | White − East Asian | 12 | 4243 | 0.385 (0.187 to 0.583) | <0.001 | 0.400 (0.202 to 0.599) | <0.001 | 0.015 |
| Thalamic volume | None | White − South Asian | 12 | 4243 | 0.796 (0.612 to 0.979) | <0.001 | 0.797 (0.613 to 0.980) | <0.001 | 0.001 |
| Thalamic volume | None | East Asian − South Asian | 12 | 4243 | 0.411 (0.225 to 0.596) | <0.001 | 0.396 (0.210 to 0.582) | <0.001 | −0.014 |
| Thalamic volume | eTIV | White − East Asian | 12 | 4243 | 0.212 (0.037 to 0.388) | 0.025 | 0.228 (0.052 to 0.403) | 0.017 | 0.015 |
| Thalamic volume | eTIV | White − South Asian | 12 | 4243 | 0.454 (0.292 to 0.617) | <0.001 | 0.455 (0.292 to 0.618) | <0.001 | 0.001 |
| Thalamic volume | eTIV | East Asian − South Asian | 12 | 4243 | 0.242 (0.078 to 0.406) | 0.008 | 0.228 (0.063 to 0.392) | 0.011 | −0.014 |

Sensitivity analysis on the current analytic sample. The ComBat-GAM harmonisation of the FreeSurfer volumes was refitted twice on the same scans and batches: unprotected (age and sex as biological covariates; the primary harmonisation) and protected (ethnoracial group added as a preserved biological covariate). Each version then entered the identical Aim-1 contrast model (ethnoracial group + cohort + age + sex, with intracranial volume added for the eTIV rows; equal-weight cohort marginal means; within-cohort SD units). The unprotected rows reproduce the printed profile contrasts (eTables 18 and 21) to within 0.001 SD. q is Benjamini–Hochberg within each head-size tier. Protection raised the White–Asian grey-matter and limbic contrasts by up to 0.10 SD while East Asian–South Asian contrasts changed by ≤0.02 SD; 1 contrast changed sign (a near-zero, nonsignificant hippocampal contrast) and 2 borderline contrasts crossed the FDR threshold. Ethnoracial group and cohort are almost completely confounded (Cramér V = 0.92; 55% of East Asian participants in CLAS, 57% of South Asian participants in MYNAH), so the increase under protection partly reflects cohort variance re-entering through the group term rather than recovered biological signal; the unprotected harmonisation therefore remains primary.

#### eTable 32. Socioeconomic Sensitivity of the Associations That Met the False Discovery Rate Threshold

| **Association** | **Source** | **As reported, estimate (95% CI)** | **Income: k of K (n)** | **Income: with the measure, estimate (95% CI)** | **Income: change toward zero, %** | **Occupation: k of K (n)** | **Occupation: with the measure, estimate (95% CI)** | **Occupation: change toward zero, %** |
| --- | --- | --- | --- | --- | --- | --- | --- | --- |
| Hypertension → deep WMH | eTable 6 | 0.233 (0.146 to 0.320) | 4 of 7 (2,487) | 0.230 to 0.233 (0.142 to 0.323) | 0.2 to 1.6 | 3 of 7 (1,257) | 0.258 to 0.267 (0.175 to 0.340) | −2.0 to −1.2 |
| Hypertension → whole-brain WMH | eTable 6 | 0.222 (0.119 to 0.325) | 4 of 7 (2,487) | 0.215 to 0.218 (0.115 to 0.321) | 0.7 to 2.3 | 3 of 7 (1,257) | 0.239 to 0.256 (0.149 to 0.330) | −3.1 to −1.6 |
| Diabetes → periventricular WMH | eTable 6 | 0.188 (0.098 to 0.277) | 4 of 7 (2,485) | 0.184 to 0.189 (0.075 to 0.293) | −2.6 to 0.6 | 3 of 7 (1,254) | 0.175 to 0.221 (0.121 to 0.313) | −1.4 to 0.5 |
| Hypertension → periventricular WMH | eTable 6 | 0.207 (0.106 to 0.309) | 4 of 7 (2,487) | 0.199 to 0.203 (0.099 to 0.305) | 0.8 to 2.5 | 3 of 7 (1,257) | 0.217 to 0.236 (0.123 to 0.311) | −3.3 to −1.6 |
| Diabetes → whole-brain WMH | eTable 6 | 0.182 (0.091 to 0.273) | 4 of 7 (2,485) | 0.179 to 0.184 (0.064 to 0.294) | −1.9 to 1.3 | 3 of 7 (1,254) | 0.177 to 0.217 (0.115 to 0.310) | −1.2 to 2.2 |
| Education (per year) → deep WMH | eTable 6 | −0.017 (−0.027 to −0.006) | 4 of 8 (2,487) | −0.017 to −0.016 (−0.027 to −0.007) | −3.0 to 3.9 | 3 of 8 (1,258) | −0.017 to −0.016 (−0.025 to −0.007) | 15.9 to 16.9 |
| Education (per year) → whole-brain WMH | eTable 6 | −0.018 (−0.029 to −0.006) | 4 of 8 (2,487) | −0.019 (−0.029 to −0.008) | −3.3 to −0.5 | 3 of 8 (1,258) | −0.018 to −0.017 (−0.026 to −0.009) | 12.5 to 13.7 |
| Education (per year) → periventricular WMH | eTable 6 | −0.017 (−0.029 to −0.006) | 4 of 8 (2,487) | −0.019 (−0.030 to −0.008) | −5.6 to −2.8 | 3 of 8 (1,258) | −0.019 to −0.017 (−0.027 to −0.009) | 10.7 to 13.9 |
| Current smoking (vs never) → periventricular WMH | eTable 6 | 0.212 (0.068 to 0.356) | 3 of 6 (1,519) | 0.230 (0.080 to 0.379) | 2.0 | 2 of 6 (568) | 0.216 (0.072 to 0.360) | 1.7 |
| Diabetes → deep WMH | eTable 6 | 0.123 (0.026 to 0.220) | 4 of 7 (2,485) | 0.121 to 0.125 (0.001 to 0.240) | −2.1 to 2.6 | 3 of 7 (1,254) | 0.119 to 0.153 (0.044 to 0.248) | −1.4 to 5.9 |
| APOE ε4 carrier → whole-brain WMH | eTable 6 | 0.101 (0.021 to 0.182) | 3 of 6 (1,515) | 0.099 to 0.103 (0.020 to 0.186) | 2.2 to 6.0 | 3 of 6 (1,198) | 0.096 to 0.123 (0.025 to 0.221) | −0.3 to 2.8 |
| Current smoking (vs never) → whole-brain WMH | eTable 6 | 0.182 (0.037 to 0.327) | 3 of 6 (1,519) | 0.197 (0.046 to 0.348) | 2.9 | 2 of 6 (568) | 0.189 (0.044 to 0.334) | 2.2 |
| APOE ε4 carrier → periventricular WMH | eTable 6 | 0.100 (0.019 to 0.180) | 3 of 6 (1,515) | 0.098 to 0.102 (0.019 to 0.185) | 1.8 to 5.7 | 3 of 6 (1,198) | 0.094 to 0.127 (0.015 to 0.239) | 1.1 to 3.1 |
| APOE ε4 carrier → deep WMH | eTable 6 | 0.097 (0.014 to 0.179) | 3 of 6 (1,515) | 0.093 to 0.097 (0.012 to 0.182) | 1.6 to 5.5 | 3 of 6 (1,198) | 0.091 to 0.113 (0.028 to 0.198) | −0.8 to 2.7 |
| Hypertension → total grey matter | eTable 6 | −0.071 (−0.107 to −0.035) | 6 of 11 (2,838) | −0.075 to −0.074 (−0.111 to −0.038) | 4.4 to 4.8 | 6 of 11 (1,846) | −0.082 to −0.078 (−0.117 to −0.043) | −1.6 to −0.5 |
| Education (per year) → total grey matter | eTable 6 | 0.011 (0.004 to 0.018) | 6 of 12 (2,838) | 0.010 (0.004 to 0.017) | 3.9 to 9.5 | 6 of 12 (1,847) | 0.011 to 0.012 (0.006 to 0.017) | 2.2 to 10.8 |
| Diabetes → subcortical grey matter | eTable 6 | −0.138 (−0.199 to −0.076) | 6 of 10 (2,836) | −0.134 to −0.131 (−0.196 to −0.071) | 0.7 to 1.9 | 6 of 10 (1,827) | −0.152 to −0.144 (−0.215 to −0.088) | 0.8 to 1.9 |
| Diabetes → thalamus | eTable 6 | −0.150 (−0.220 to −0.081) | 6 of 10 (2,836) | −0.150 to −0.146 (−0.224 to −0.069) | −1.4 to 2.0 | 6 of 10 (1,827) | −0.159 to −0.155 (−0.231 to −0.087) | 2.8 to 4.1 |
| BMI (per kg/m²) → amygdala | eTable 6 | 0.015 (0.007 to 0.022) | 5 of 9 (1,849) | 0.015 (0.007 to 0.023) | 0.1 to 0.6 | 6 of 9 (1,774) | 0.016 (0.008 to 0.023) | −1.8 to −1.3 |
| Hypertension → accumbens | eTable 6 | −0.148 (−0.230 to −0.066) | 6 of 10 (2,838) | −0.151 to −0.145 (−0.231 to −0.072) | −2.7 to 0.7 | 6 of 10 (1,846) | −0.179 to −0.175 (−0.234 to −0.116) | −0.9 to −0.3 |
| Diabetes → putamen | eTable 6 | −0.146 (−0.231 to −0.062) | 6 of 10 (2,836) | −0.134 to −0.130 (−0.218 to −0.049) | 0.6 to 2.3 | 6 of 10 (1,827) | −0.153 to −0.146 (−0.225 to −0.070) | 2.6 to 3.0 |
| Education (per year) → hippocampus | eTable 6 | 0.010 (0.004 to 0.016) | 6 of 12 (2,838) | 0.008 (0.002 to 0.015) | 9.8 to 13.6 | 6 of 12 (1,847) | 0.007 to 0.009 (0.002 to 0.015) | 10.4 to 29.9 |
| Diabetes → hippocampus | eTable 6 | −0.128 (−0.213 to −0.042) | 6 of 11 (2,836) | −0.124 to −0.119 (−0.211 to −0.036) | −0.3 to 4.6 | 6 of 11 (1,827) | −0.142 to −0.136 (−0.229 to −0.054) | −6.5 to −4.3 |
| Education (per year) → amygdala | eTable 6 | 0.010 (0.003 to 0.017) | 6 of 11 (2,838) | 0.008 to 0.009 (0.002 to 0.016) | 8.3 to 15.3 | 6 of 11 (1,847) | 0.007 to 0.008 (−0.001 to 0.016) | 19.3 to 23.1 |
| APOE ε4 carrier → hippocampus | eTable 6 | −0.094 (−0.159 to −0.028) | 5 of 9 (1,833) | −0.103 to −0.099 (−0.168 to −0.035) | 1.1 to 2.5 | 5 of 9 (1,538) | −0.099 to −0.089 (−0.160 to −0.027) | 2.9 to 3.2 |
| Diabetes → lacune count | eTable 6 | 0.445 (0.210 to 0.681) | 3 of 7 (2,244) | 0.487 (0.251 to 0.723) | −2.9 | 2 of 7 (1,209) | 0.454 (0.218 to 0.689) | 0.6 |
| Diabetes → lacune presence (log odds ratio) | eTable 6 | 0.395 (0.152 to 0.638) | 4 of 8 (2,514) | 0.422 to 0.435 (0.190 to 0.679) | −2.5 to −0.8 | 2 of 8 (1,209) | 0.400 to 0.422 (0.156 to 0.643) | 1.7 to 2.5 |
| Education (per year) → global cognition | eTable 7 | 0.100 (0.082 to 0.118) | 5 of 13 (3,532) | 0.098 to 0.098 (0.081 to 0.116) | 0.7 to 1.4 | 6 of 13 (6,370) | 0.092 to 0.094 (0.074 to 0.113) | 6.2 to 7.6 |
| Diabetes → processing speed | eTable 7 | −0.239 (−0.302 to −0.176) | 5 of 9 (3,301) | −0.233 to −0.231 (−0.297 to −0.169) | 0.4 to 1.2 | 4 of 9 (2,779) | −0.234 to −0.228 (−0.292 to −0.163) | 0.6 to 1.5 |
| Diabetes → executive function | eTable 7 | −0.196 (−0.298 to −0.094) | 4 of 9 (2,464) | −0.202 to −0.197 (−0.301 to −0.103) | −0.1 to 3.5 | 5 of 9 (5,149) | −0.210 to −0.180 (−0.281 to −0.082) | −1.7 to 1.9 |
| Diabetes → memory | eTable 7 | −0.116 (−0.177 to −0.054) | 5 of 10 (3,156) | −0.107 to −0.106 (−0.160 to −0.052) | −3.6 to −2.0 | 6 of 10 (5,823) | −0.121 to −0.113 (−0.182 to −0.045) | −0.4 to 0.5 |
| Diabetes → global cognition | eTable 7 | −0.090 (−0.141 to −0.039) | 5 of 11 (3,529) | −0.090 to −0.089 (−0.140 to −0.039) | −4.8 to −4.1 | 6 of 11 (6,022) | −0.087 to −0.083 (−0.135 to −0.032) | 1.1 to 1.9 |
| Hypertension → processing speed | eTable 7 | −0.105 (−0.176 to −0.035) | 5 of 10 (3,303) | −0.110 to −0.109 (−0.180 to −0.039) | 1.7 to 2.7 | 4 of 10 (2,781) | −0.111 to −0.109 (−0.184 to −0.035) | 1.3 to 2.5 |
| Subcortical grey matter → global cognition | eTable 14 | 0.101 (0.056 to 0.146) | 5 of 10 (2,115) | 0.092 to 0.097 (0.032 to 0.152) | 0.2 to 5.3 | 6 of 10 (1,847) | 0.108 to 0.110 (0.063 to 0.156) | 1.4 to 2.5 |
| Hippocampus → global cognition | eTable 14 | 0.112 (0.051 to 0.173) | 5 of 11 (2,115) | 0.104 to 0.106 (0.041 to 0.168) | 2.9 to 4.6 | 6 of 11 (1,847) | 0.114 to 0.124 (0.054 to 0.174) | −2.2 to −0.1 |
| Total grey matter → global cognition | eTable 14 | 0.153 (0.072 to 0.234) | 5 of 12 (2,115) | 0.151 to 0.153 (0.067 to 0.235) | −1.4 to −0.4 | 6 of 12 (1,847) | 0.158 to 0.165 (0.081 to 0.243) | −1.3 to 0.3 |
| Thalamus → global cognition | eTable 14 | 0.075 (0.034 to 0.117) | 5 of 10 (2,115) | 0.067 to 0.068 (0.025 to 0.110) | 4.8 to 5.9 | 6 of 10 (1,847) | 0.076 to 0.080 (0.032 to 0.120) | 3.2 to 4.5 |
| Putamen → global cognition | eTable 14 | 0.063 (0.026 to 0.100) | 5 of 10 (2,115) | 0.062 to 0.063 (0.025 to 0.099) | −1.9 to 0.8 | 6 of 10 (1,847) | 0.064 to 0.071 (0.033 to 0.109) | 0.0 to 2.3 |
| Accumbens → global cognition | eTable 14 | 0.093 (0.035 to 0.152) | 5 of 10 (2,115) | 0.086 to 0.087 (0.025 to 0.148) | 4.4 to 5.7 | 6 of 10 (1,847) | 0.105 to 0.110 (0.074 to 0.146) | −1.5 to 1.0 |
| Whole-brain WMH → global cognition | eTable 14 | −0.089 (−0.153 to −0.024) | 3 of 9 (1,764) | −0.088 to −0.085 (−0.152 to −0.021) | 1.1 to 2.8 | 3 of 9 (1,258) | −0.110 to −0.091 (−0.162 to −0.020) | 0.4 to 3.3 |
| Lacune count → global cognition | eTable 14 | −0.114 (−0.211 to −0.017) | 3 of 8 (1,789) | −0.107 to −0.105 (−0.208 to −0.005) | 0.1 to 1.9 | 3 of 8 (1,311) | −0.108 to −0.094 (−0.212 to −0.004) | −2.7 to −1.3 |
| Accumbens → memory | eTable 14 | 0.062 (0.022 to 0.103) | 5 of 10 (1,779) | 0.053 to 0.056 (0.016 to 0.094) | 2.8 to 8.2 | 6 of 10 (1,790) | 0.067 to 0.074 (0.034 to 0.113) | −0.3 to 2.6 |
| Thalamus → memory | eTable 14 | 0.071 (0.025 to 0.117) | 5 of 10 (1,779) | 0.058 to 0.060 (0.011 to 0.105) | 6.7 to 10.0 | 6 of 10 (1,790) | 0.078 to 0.086 (0.037 to 0.133) | −1.3 to 0.9 |
| Whole-brain WMH → memory | eTable 14 | −0.048 (−0.084 to −0.012) | 3 of 8 (1,460) | −0.039 to −0.037 (−0.074 to −0.002) | 5.1 to 10.5 | 3 of 8 (1,203) | −0.054 to −0.050 (−0.089 to −0.014) | 2.6 to 4.6 |
| Hippocampus → memory | eTable 14 | 0.098 (0.019 to 0.177) | 5 of 11 (1,779) | 0.086 to 0.087 (0.004 to 0.168) | 4.2 to 5.0 | 6 of 11 (1,790) | 0.101 to 0.110 (0.036 to 0.175) | −4.5 to −2.9 |
| Total grey matter → memory | eTable 14 | 0.089 (0.015 to 0.162) | 5 of 11 (1,779) | 0.077 to 0.080 (0.009 to 0.146) | 1.1 to 4.3 | 6 of 11 (1,790) | 0.094 to 0.103 (0.031 to 0.175) | −4.6 to −2.2 |
| Lacune count → memory | eTable 14 | −0.095 (−0.173 to −0.016) | 3 of 8 (1,455) | −0.089 to −0.087 (−0.159 to −0.018) | −1.6 to 0.5 | 3 of 8 (1,256) | −0.088 to −0.085 (−0.156 to −0.015) | −1.6 to −0.3 |
| Subcortical grey matter → memory | eTable 14 | 0.065 (0.008 to 0.122) | 5 of 10 (1,779) | 0.044 to 0.047 (−0.012 to 0.103) | 10.2 to 15.1 | 6 of 10 (1,790) | 0.069 to 0.079 (0.027 to 0.131) | −0.5 to 1.7 |
| Whole-brain WMH → processing speed | eTable 14 | −0.080 (−0.114 to −0.045) | 4 of 9 (2,269) | −0.078 to −0.075 (−0.113 to −0.038) | −0.9 to 2.6 | 3 of 9 (1,240) | −0.086 to −0.084 (−0.117 to −0.051) | 1.8 to 3.1 |
| Thalamus → processing speed | eTable 14 | 0.140 (0.068 to 0.212) | 5 of 9 (2,536) | 0.122 to 0.125 (0.040 to 0.203) | 1.2 to 3.6 | 4 of 9 (1,495) | 0.146 to 0.157 (0.088 to 0.204) | −0.1 to 0.9 |
| Hippocampus → processing speed | eTable 14 | 0.119 (0.051 to 0.186) | 5 of 10 (2,536) | 0.110 to 0.111 (0.042 to 0.177) | 1.7 to 3.1 | 4 of 10 (1,495) | 0.123 to 0.133 (0.063 to 0.184) | −2.4 to 0.1 |
| Total grey matter → processing speed | eTable 14 | 0.174 (0.032 to 0.317) | 5 of 10 (2,536) | 0.158 to 0.161 (0.009 to 0.307) | 0.4 to 2.3 | 4 of 10 (1,495) | 0.175 to 0.195 (0.044 to 0.319) | −2.2 to −0.3 |
| Subcortical grey matter → processing speed | eTable 14 | 0.105 (0.019 to 0.190) | 5 of 9 (2,536) | 0.088 to 0.091 (−0.002 to 0.177) | 2.2 to 5.7 | 4 of 9 (1,495) | 0.115 to 0.126 (0.041 to 0.188) | −2.8 to 1.9 |
| Accumbens → processing speed | eTable 14 | 0.080 (0.016 to 0.144) | 5 of 9 (2,536) | 0.071 to 0.073 (0.005 to 0.140) | 1.2 to 3.5 | 4 of 9 (1,495) | 0.085 to 0.094 (0.028 to 0.146) | −4.3 to 2.9 |

Sensitivity analysis of all 54 associations that met the false discovery rate threshold in the primary analyses (eTables 6, 7 and 14). For each association, each cohort’s socioeconomic measure was added to its cohort-specific model in source categories, one measure at a time, the model without it was refitted on the same participants, and the cohort estimates were re-pooled by restricted-maximum-likelihood random effects. Household income or financial position was available in CU-RISK, Gothenburg H70, KLOSCAD, MYNAH, TIGER, and UK Biobank and occupation or occupational position in CLAS, Gothenburg H70, KLOSCAD, MAS, MYNAH, and TIGER (eight cohorts in all); k of K gives the cohorts with the measure among those contributing to the association. Estimates are on the scale of the source eTable (SD per exposure contrast or per SD of the predictor; log odds for lacune presence). As a robustness check on the KLOSCAD linkage, estimates with the measure are shown as the range over five alternative linkage specifications, with the 95% CI from the primary specification; change toward zero is relative to the same participants without the measure, and negative values indicate a stronger association. Every association kept its direction. The associations that attenuated or depended on the linkage specification were education (per year) with hippocampal and amygdala volume and thalamic and accumbens volume with memory; the 95% CI with the measure included zero only for education with amygdala volume (occupation added) and subcortical grey matter with processing speed (income added). The measures retain their source categories and are not harmonised across cohorts.

#### eTable 33. Count Outcomes: Omnibus Tests, Compatibility Bounds and the Smallest Detectable Rate Ratio

| **Item** | **Outcome** | **Contrast or exposure** | **Estimate (95% CI)** | **Smallest detectable ratio (80% power)** | **P / q** |
| --- | --- | --- | --- | --- | --- |
| Three-group omnibus (negative binomial, no cohort term) | Basal-ganglia PVS count | White / East Asian / South Asian (n 3426; k=8) | LR chi-square 5.54, 2 df | — | *P =* 0*.06; q =* 0*.*251 |
| Pairwise contrast (negative binomial; eTable 19) | Basal-ganglia PVS count | White / East Asian | 0.99 (0.90 to 1.09) | 1.15 | 0.860 |
| Pairwise contrast (negative binomial; eTable 19) | Basal-ganglia PVS count | White / South Asian | 1.28 (1.03 to 1.58) | 1.35 | 0.0230 |
| Pairwise contrast (negative binomial; eTable 19) | Basal-ganglia PVS count | East Asian / South Asian | 1.29 (1.04 to 1.60) | 1.36 | 0.0212 |
| Three-group omnibus (negative binomial, no cohort term) | Centrum-semiovale PVS count | White / East Asian / South Asian (n 3426; k=8) | LR chi-square 0.25, 2 df | — | *P =* 0*.*88*; q =* 0*.*884 |
| Pairwise contrast (negative binomial; eTable 19) | Centrum-semiovale PVS count | White / East Asian | 1.05 (0.88 to 1.25) | 1.29 | 0.620 |
| Pairwise contrast (negative binomial; eTable 19) | Centrum-semiovale PVS count | White / South Asian | 1.00 (0.70 to 1.43) | 1.66 | 0.988 |
| Pairwise contrast (negative binomial; eTable 19) | Centrum-semiovale PVS count | East Asian / South Asian | 0.96 (0.67 to 1.38) | 1.68 | 0.820 |
| Three-group omnibus (negative binomial, no cohort term) | Total PVS count | White / East Asian / South Asian (n 3426; k=8) | LR chi-square 2.88, 2 df | — | *P =* 0*.24; q =* 0*.*396 |
| Pairwise contrast (negative binomial; eTable 19) | Total PVS count | White / East Asian | 1.00 (0.92 to 1.10) | 1.14 | 0.930 |
| Pairwise contrast (negative binomial; eTable 19) | Total PVS count | White / South Asian | 1.18 (0.97 to 1.43) | 1.31 | 0.0911 |
| Pairwise contrast (negative binomial; eTable 19) | Total PVS count | East Asian / South Asian | 1.17 (0.97 to 1.43) | 1.32 | 0.108 |
| Three-group omnibus (negative binomial, no cohort term) | Lacune count | White / East Asian / South Asian (n 4013; k=9) | LR chi-square 2.42, 2 df | — | *P =* 0*.*30*; q =* 0*.*396 |
| Pairwise contrast (negative binomial; eTable 19) | Lacune count | White / East Asian | 1.15 (0.88 to 1.51) | 1.47 | 0.300 |
| Pairwise contrast (negative binomial; eTable 19) | Lacune count | White / South Asian | 0.88 (0.61 to 1.29) | 1.72 | 0.526 |
| Pairwise contrast (negative binomial; eTable 19) | Lacune count | East Asian / South Asian | 0.77 (0.53 to 1.11) | 1.70 | 0.158 |
| Risk factor → count outcome (primary Aim 2 pooled model; eTable 6) | Basal-ganglia PVS count | Diabetes (yes vs no) | 1.02 (0.84 to 1.24) | 1.32 | 0.840 |
| Risk factor → count outcome (primary Aim 2 pooled model; eTable 6) | Centrum-semiovale PVS count | Diabetes (yes vs no) | 0.84 (0.65 to 1.09) | 1.45 | 0.181 |
| Risk factor → count outcome (primary Aim 2 pooled model; eTable 6) | Total PVS count | Diabetes (yes vs no) | 0.98 (0.85 to 1.14) | 1.23 | 0.796 |
| Risk factor → count outcome (primary Aim 2 pooled model; eTable 6) | Lacune count | Diabetes (yes vs no) | 1.56 (1.23 to 1.98) | 1.40 | 0.000213 |
| Risk factor → count outcome (primary Aim 2 pooled model; eTable 6) | BG-PVS >= 1 (logistic) | Diabetes (yes vs no) | 0.88 (0.61 to 1.27) | 1.68 | 0.499 |
| Risk factor → count outcome (primary Aim 2 pooled model; eTable 6) | CSO-PVS >= 1 (logistic) | Diabetes (yes vs no) | 1.04 (0.84 to 1.30) | 1.36 | 0.692 |
| Risk factor → count outcome (primary Aim 2 pooled model; eTable 6) | Lacune >= 1 (logistic) | Diabetes (yes vs no) | 1.48 (1.16 to 1.89) | 1.42 | 0.00145 |
| Risk factor → count outcome (primary Aim 2 pooled model; eTable 6) | Basal-ganglia PVS count | Hypertension (yes vs no) | 1.07 (0.98 to 1.17) | 1.13 | 0.115 |
| Risk factor → count outcome (primary Aim 2 pooled model; eTable 6) | Centrum-semiovale PVS count | Hypertension (yes vs no) | 1.19 (1.01 to 1.39) | 1.25 | 0.0350 |
| Risk factor → count outcome (primary Aim 2 pooled model; eTable 6) | Total PVS count | Hypertension (yes vs no) | 1.09 (1.01 to 1.19) | 1.12 | 0.0325 |
| Risk factor → count outcome (primary Aim 2 pooled model; eTable 6) | Lacune count | Hypertension (yes vs no) | 1.57 (1.11 to 2.21) | 1.63 | 0.0103 |
| Risk factor → count outcome (primary Aim 2 pooled model; eTable 6) | BG-PVS >= 1 (logistic) | Hypertension (yes vs no) | 1.02 (0.89 to 1.17) | 1.22 | 0.793 |
| Risk factor → count outcome (primary Aim 2 pooled model; eTable 6) | CSO-PVS >= 1 (logistic) | Hypertension (yes vs no) | 1.12 (0.95 to 1.32) | 1.26 | 0.174 |
| Risk factor → count outcome (primary Aim 2 pooled model; eTable 6) | Lacune >= 1 (logistic) | Hypertension (yes vs no) | 1.43 (1.00 to 2.03) | 1.65 | 0.0475 |

Omnibus rows: likelihood-ratio test of the 2-df ethnoracial-group term in the negative-binomial model (group + age + sex + years of education; no cohort term, so the contrasts are between-cohort comparisons), with Benjamini–Hochberg q across the four count outcomes. Contrast rows: rate ratio of the first-named group to the second with Wald 95% CI; the smallest detectable rate ratio is the ratio the observed standard error could detect at 80% power with two-sided alpha 0.05 (exp(2.80 SE)). Risk-factor rows: the primary pooled Aim 2 estimates (restricted-maximum-likelihood; k cohorts as in eTable 6) expressed as rate or odds ratios with the same compatibility reading. A null result excludes only ratios outside its interval.

#### eFigure 1. Group-Specific Vascular Risk Slopes

Group-specific slopes from one-stage models adjusted for cohort, age, and sex, without education or intracranial volume. Global cognition is the three-domain composite, not the screening score used in primary two-stage analyses. Intervals are 95% CIs. Nominal omnibus interaction tests include all estimable groups; White, East Asian, and South Asian slopes are plotted. WMH inputs exclude the 13 CU-RISK measurements that failed quality control. WMH indicates white matter hyperintensities.

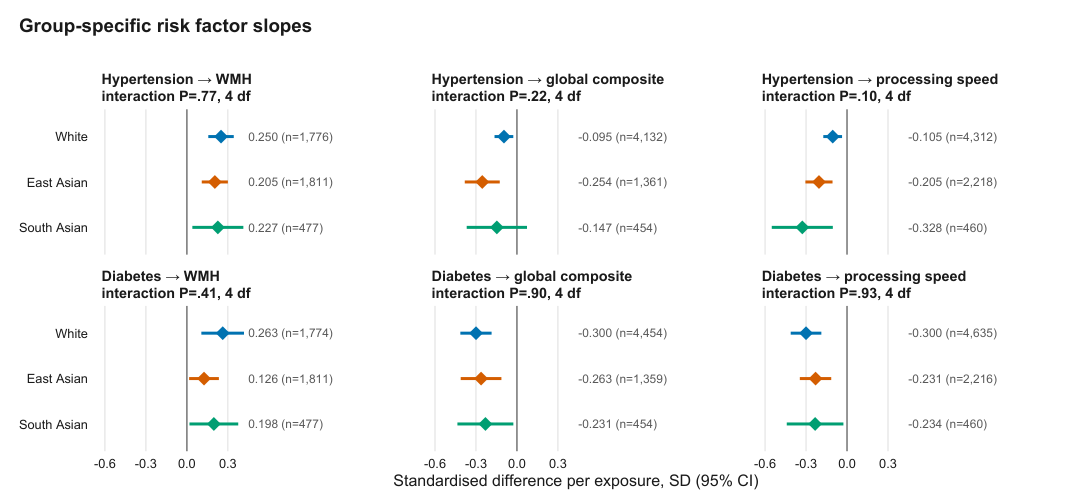

#### eFigure 2. Joint Tests of Diabetes and Hypertension Associations With Deep Grey Matter

A, diabetes associations with five deep grey-matter nuclei. B, hippocampal and amygdala associations as a limbic comparator. C, hypertension associations with the five nuclei. Coloured points show cohort estimates, sized by sample size; filled diamonds show multivariate random-effects estimates with 95% CIs, and open diamonds show univariate estimates. Joint and mean-effect tests are printed in each panel. Models account for within-participant covariance and adjust for age, sex, education, and intracranial volume. Outcomes are standardised within cohort.

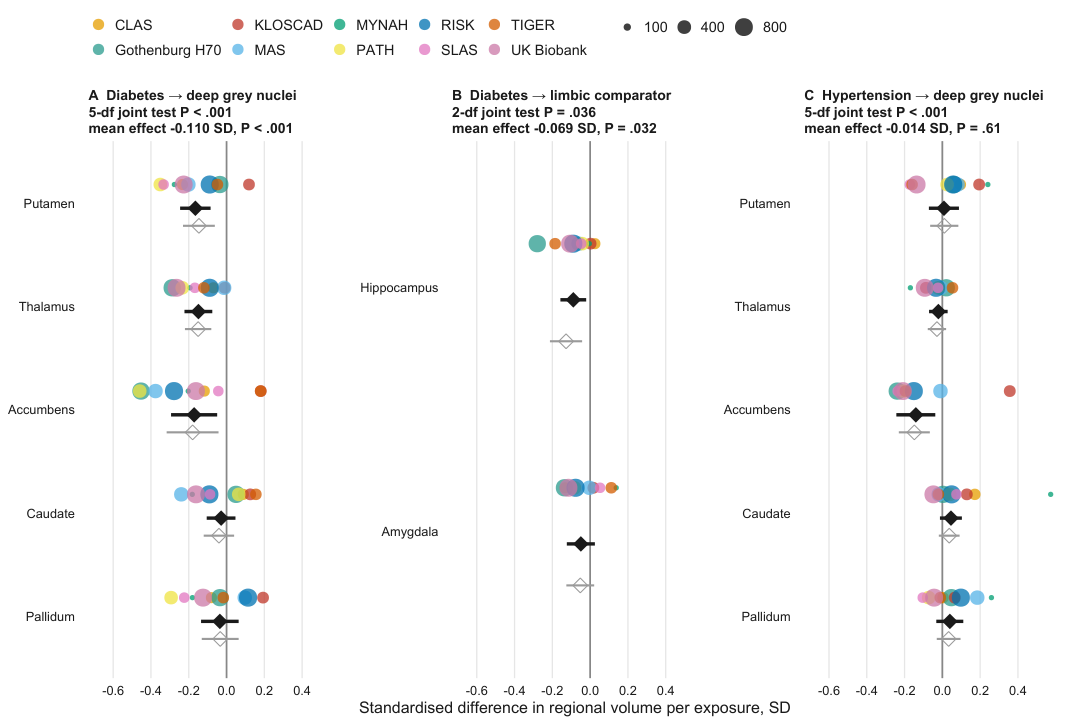

#### eFigure 3. Bridge-Only Versus Cohort-Adjusted Group Contrasts

Pooled cohort-adjusted estimates are plotted against estimates restricted to cohorts containing both compared groups. A, standardised brain and cognitive outcomes; the shaded band spans 0.20 SD on either side of the identity line. B, binary vascular-risk prevalence differences, in percentage points. Bars represent 95% CIs; symbols identify concordant, attenuated, or discordant estimates. White–Asian contrasts use UK Biobank as their sole within-cohort comparison. Group contrasts retain their original direction conventions.

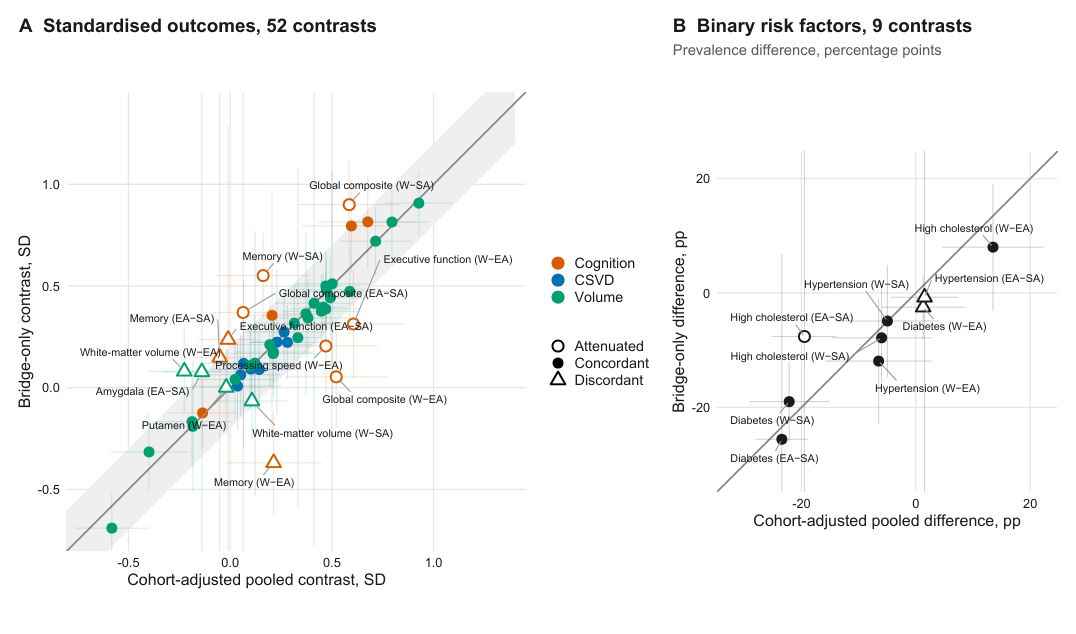

#### eFigure 4. Within-Cohort WMH Contrasts Across Model Specifications

A, the White–South Asian WMH contrast within UK Biobank as sample selection, transformation, covariates, and group coding are changed sequentially; sample sizes vary across steps. B, within-cohort contrasts on identical participants under sequential covariate adjustment in UK Biobank and EDIS. Positive values indicate lower WMH in South Asian participants. Points and bars represent standardised differences and 95% CIs. These are specification-sensitivity analyses, not independent replications. EDIS indicates Epidemiology of Dementia in Singapore; WMH, white matter hyperintensities. Panel B uses every participant with whole-brain WMH, age, sex, education, and intracranial volume (UK Biobank n = 351; EDIS n = 564). eTable 24 additionally requires a valid native WMH volume and total white-matter volume on the same participants (EDIS n = 552), on which the EDIS East Asian–South Asian contrast is 0.22 SD before and 0.05 SD after intracranial-volume adjustment; the EDIS contrast is therefore sensitive to this support definition, whereas for UK Biobank eTable 24 now also includes 8 participants whose education was recovered in December 2026 (n = 359; 0.00 SD after adjustment); this panel was not refitted.

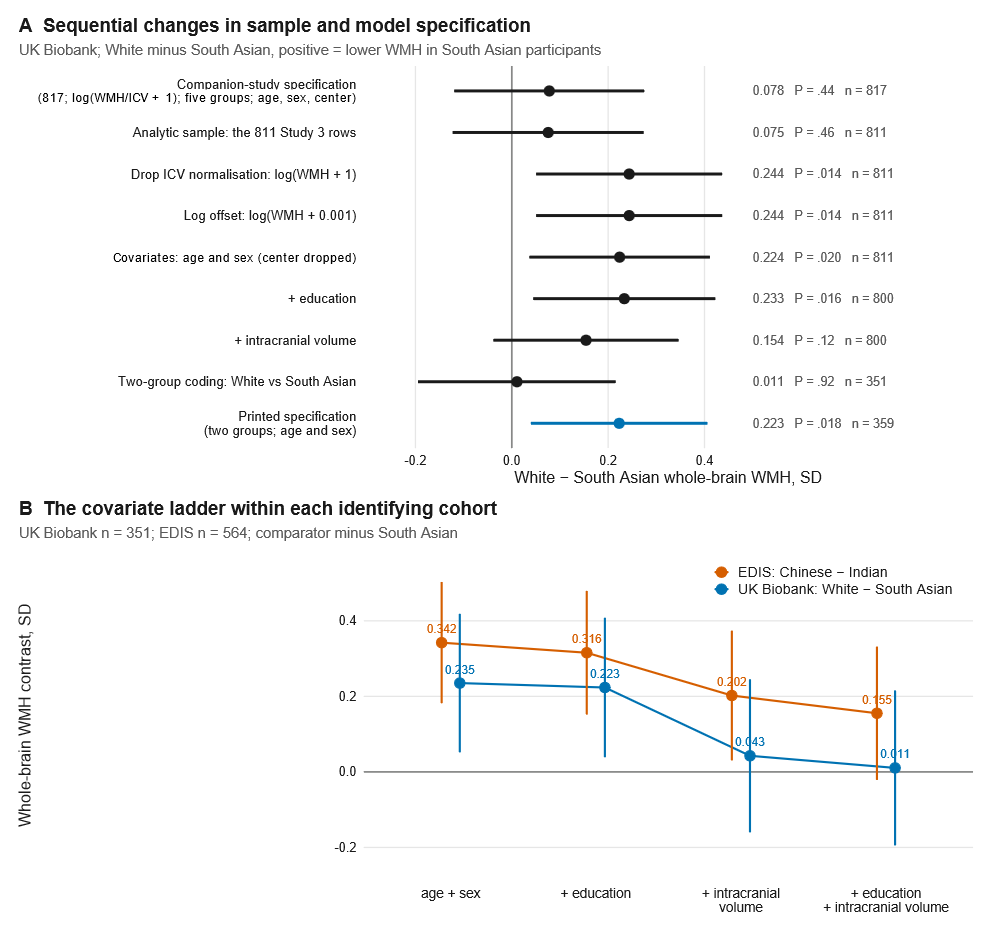

#### eFigure 5. South Asian Diabetes and Brain Profiles on Aligned Samples

A, age- and sex-adjusted diabetes odds ratios for South Asian participants versus the named within-cohort comparator, using the full cohort and the subset with WMH, with additional BMI adjustment where available. B, standardised brain-measure contrasts on identical participants, adjusted for age, sex, education, and intracranial volume. WMH contrasts are comparator minus South Asian (Indian); structural-volume contrasts reverse that direction. Positive values therefore indicate lower WMH or larger volume in the South Asian (Indian) group. Bars represent 95% CIs. EDIS has no BMI measure. BMI indicates body mass index; EDIS, Epidemiology of Dementia in Singapore; WMH, white matter hyperintensities.

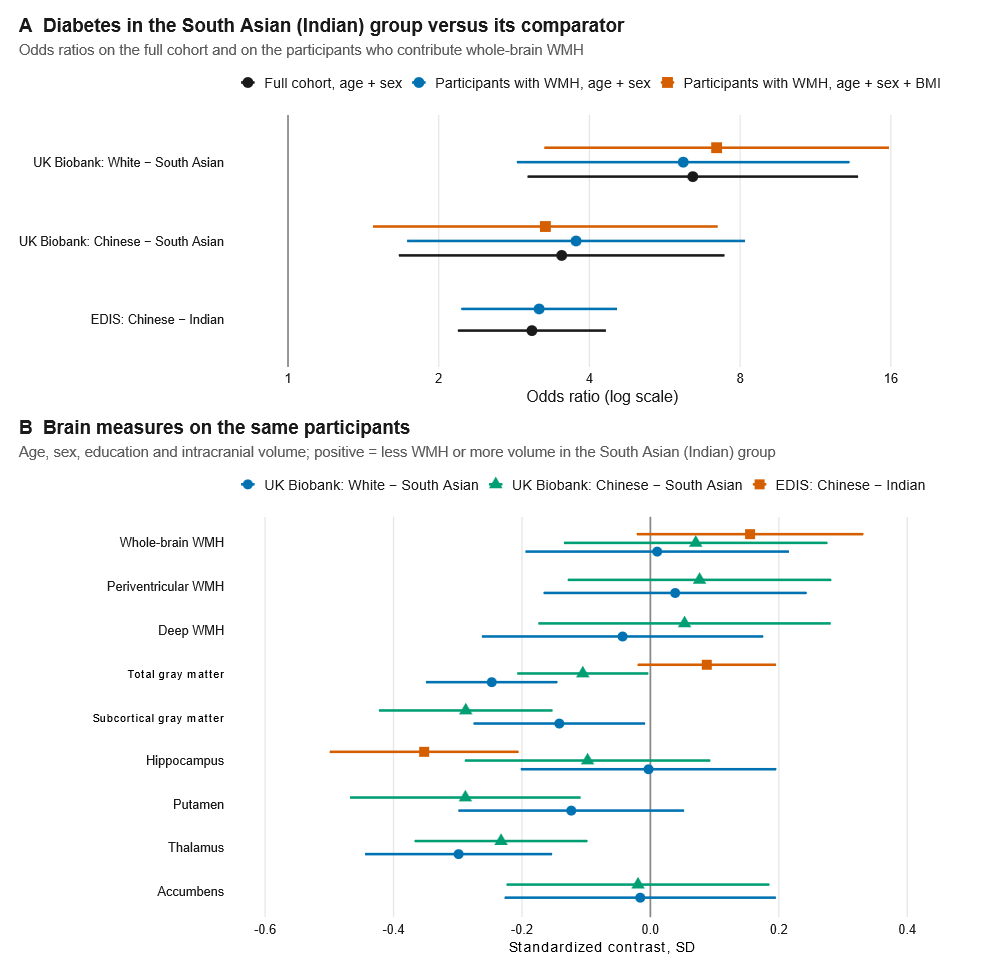

#### eFigure 6. Robustness of FDR-Surviving Pooled Associations

A, risk factor–brain associations. B, brain–cognition and risk factor–cognition associations, shown on the following page. Diamonds represent pooled estimates; the line key distinguishes Wald and Knapp–Hartung 95% CIs, prediction intervals, and leave-one-cohort-out ranges. This broader display retains the secondary-exposure and structural–cognition estimates omitted from the focused main Figure 2. The 52 standardised-scale associations are drawn from 54 selected nondepression findings; the diabetes–lacune-presence odds ratio and lacune-count rate ratio are reported in eTable 6 rather than on this axis. Lacune count is per lacune. Education is per year and BMI per kg/m²; other exposure contrasts retain their model coding. Global cognition is screening-based. FDR indicates false discovery rate; k, contributing cohorts.

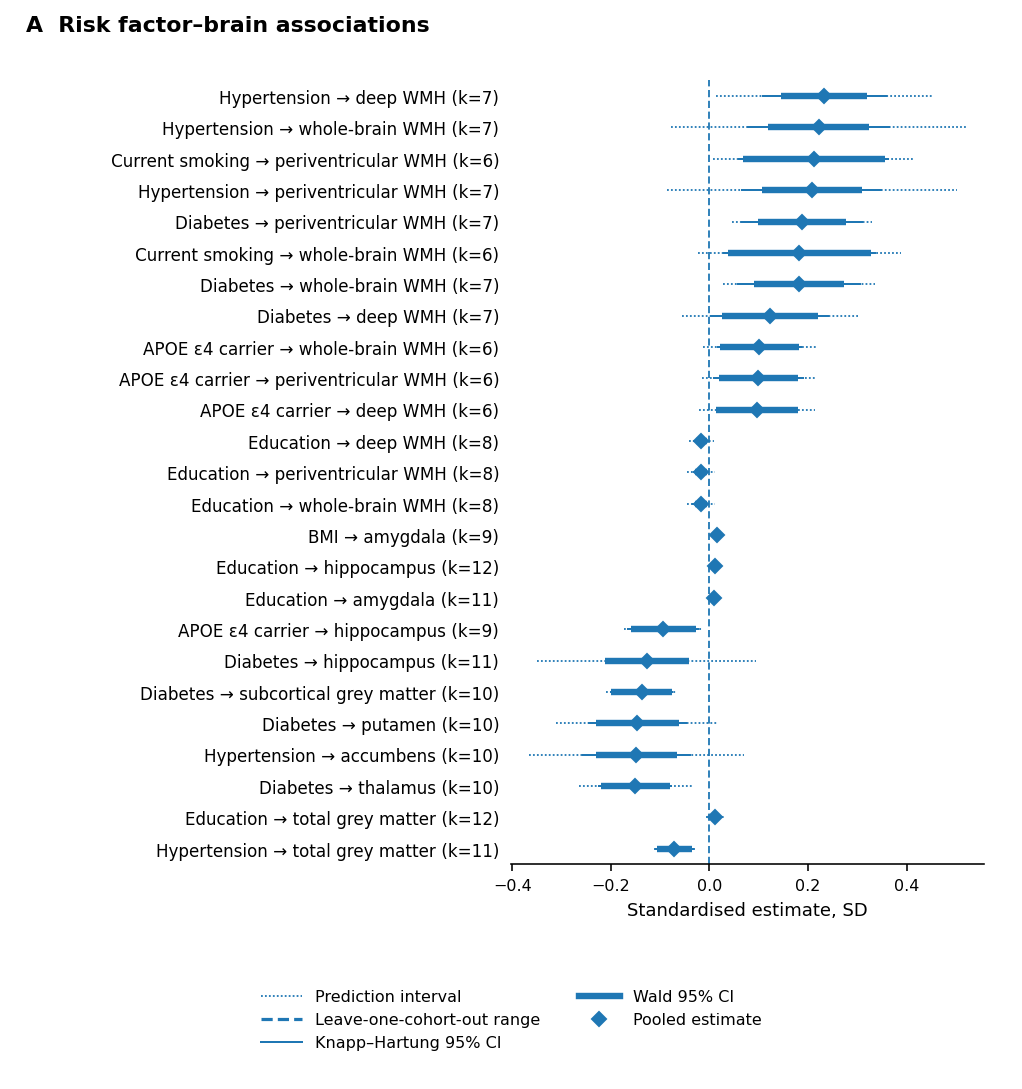

**eFigure 6 (continued).**

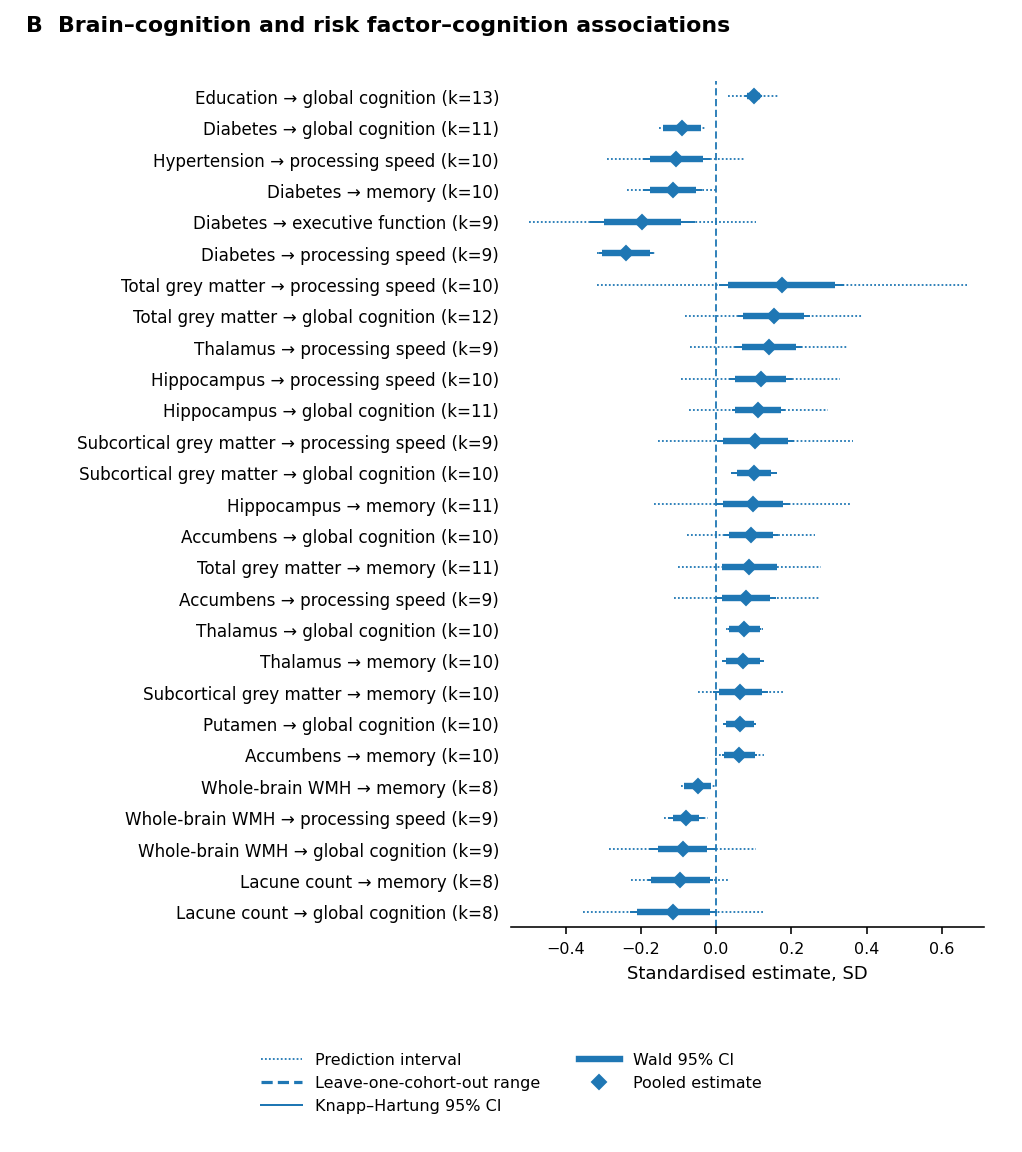
